# Trio meta-analysis finds disease genes and quantifies diagnostic evidence

**DOI:** 10.64898/2026.12.21.26371134

**Authors:** Mikhail A. Moldovan, Sarah U. Morton, Jeremy Guez, Gaëlle Hayot, Juliet Hampstead, Laura E. Covill, Ivan Adzhubei, Shilpa Nadimpalli Kobren, Andrés Hernández-García, Bum Jun Kim, Daryl A. Scott, Undiagnosed Diseases Network, The SPARK Consortium Diseases (GREGoR) Consortium Genomics Research to Elucidate the Genetics of Rare, Sarah Stenton, Isabelle Maystadt, Edwin Ferren, Dana Mittag, Samuel Zinner, Bri Dingmann, Marie Varnet, Erica Fernandes, Candace Gamble, Holland Tapp, Elisa Pisaneschi, Lorenzo Sinibaldi, Melanie Rama, Zhancheng Zhang, Aurélien Trimouille, Christophe Philippe, Christine Seidman, John Seidman, Jane Newburger, Amy Roberts, Bruce D. Gelb, Martin Tristani-Firouzi, Martina Brueckner, Bram Gorissen, Frances High, Patricia Donahoe, Yufeng Shen, Konrad J. Karczewski, Anne O’Donnell-Luria, Christian Gilissen, Christelle Golzio, Wendy K. Chung, Kaitlin E. Samocha, Shamil R. Sunyaev

## Abstract

Dominant monogenic diseases affecting children are frequently caused by *de novo* variants in protein-coding genes^1–3^. Diagnosis relies on both knowledge of gene-disease associations and accurate interpretation of variants in the context of clinical features^4^. Despite progress in the field, the majority of disease genes remain undiscovered due to limited sizes of individual cohorts and methodological limitations^2,5,6^. Here, we introduce a summary-statistics framework for joint analysis of disease-trio cohorts which does not require access to individual *de novo* variants. We applied this approach to 74,215 trios across 12 rare disease datasets spanning five groups of congenital conditions. Our analysis identified 586 significant gene-disease associations, including 65 novel candidate genes. Leveraging shared genetic architecture across rare disease classes^7–10^, we further nominated 16 genes for phenotypic expansion. Finally, to support variant-level clinical interpretation, we developed an approach that estimates the probability that an observed *de novo* variant is causally responsible for a specific diagnosis in the context of a broader phenotype. These estimates integrate *de novo* enrichment observed across disease-trio cohorts with variant functional annotations and pathogenicity scores. Together, our results provide a scalable framework connecting rare disease gene discovery with quantitative interpretation of individual variants to support genetic diagnoses.

## Introduction

In human populations with limited consanguinity, monogenic developmental disorders are most frequently caused by heterozygous variants^3^. For severe, early-onset conditions, causal variants are less likely to be transmitted across generations because affected individuals often have reduced survival or reproductive fitness^11–13^. Consequently, disease-driving *de novo* variants are enriched within cohorts ascertained by the conditions they cause. Prior studies have established powerful frameworks that identify protein-coding disease genes by testing enrichment of *de novo* variants, identified from parent-child trios, over background rates determined by estimates from mutation rate models^1,14–16^. Large-scale sequencing of growing numbers of trios ascertained for pediatric conditions has enabled increasingly sensitive detection of gene-disease associations^2,6,9,17–19^. From a methodological viewpoint, statistical power has been further increased by integrating complementary sources of evidence and by reducing noise with improvements in functional predictions and estimates of mutation rate^2,16,17,20–22^.

Despite substantial progress, the catalog of monogenic disease associations remains incomplete, as scaling of trio cohorts is effort- and time-intensive^2,6,23^. Recent analyses of large population sequencing datasets indicate that among the 1000 genes under the strongest selective constraint, 612 to 640 lack established disease associations in OMIM^24–26^. Development of new methods and analyses across existing cohorts provide an alternative strategy to identify additional genetic associations^2,8,9,18^. As many datasets are analyzed in isolation due to technical and privacy issues, it is important to create methods that rely on summary-level information only^9,17,20^.

An additional challenge is the interpretation and phenotypic characterization of individual variants in known disease-causing genes. In a clinical setting, disease may be misattributed to a bystander variant in a disease gene when the patient’s phenotype is non-specific or only partially matches the associated features^4^. In research, the same misattribution can lead to erroneous phenotypic expansions, ultimately resulting in less precise characterization of syndrome-specific features^27,28^. Together with technical artefacts and incomplete penetrance^29^, this uncertainty obscures the diagnostic value of genetic evidence.

We address these challenges through an aggregated analysis of *de novo* variation across 54,297 published and 19,918 unpublished trios ascertained for five groups of rare conditions across 12 datasets. We developed and applied Association Statistics for Clustering and Enrichment of De novo variants (ASCEND), a summary-statistics framework for high-powered disease-gene discovery by meta-analysis without direct variant-level data sharing. Across groups of conditions, ASCEND identified 65 candidate disease genes not currently represented in disease databases. Analyzing pairs of conditions, we further identified 16 candidates for phenotypic expansion, consistent with shared genetic architecture.

Beyond gene discovery, we estimate the probability that an observed variant is causally responsible for a diagnosis, providing a disease-specific interpretable measure of diagnostic evidence. Together, these approaches support both scalable disease-gene discovery and probabilistic interpretation of individual variants. The cohort-level summary statistics generated across datasets are available in Supplementary Tables, and the diagnostic framework is implemented in an accompanying web server (https://sunyaevlab.connect.hms.harvard.edu/ascend-diag/).

### ASCEND algorithm overview

Building on the previous work^2,15,20,21,30^, we developed ASCEND (Association Statistics for Clustering and ENrichment of De novo variants), a statistical framework that leverages *de novo* variation in parent-child trio cohorts ascertained for pediatric conditions to identify disease-associated genes. For each cohort, ASCEND calculates three types of gene-level summary statistics from variant-level data (Fig. 1a), which remain shareable under restrictions on variant-level data (Supplementary Text S2). These summaries are designed to capture biologically relevant properties of *de novo* variation while allowing analytical assessment of significance of the observed signal. The framework considers: (i) counts of predicted loss-of-function (pLoF) variants, (ii) mutation-rate-weighted scores of observed missense variants, and (iii) mutation-rate-weighted positions of observed missense variants relative to the translation start site. Under the null, pLoF counts follow a Poisson distribution, while the latter two quantities are uniformly distributed by construction, enabling analytical tests of missense enrichment and clustering along the coding sequence. These summaries can be aggregated across trio cohorts, allowing ASCEND to perform meta-analysis using closed-form statistical tests. Finally, ASCEND incorporates gene-level loss-of-function constraint estimates from the Genome Aggregation Database (gnomAD v4.1.1; n = 730,947) into a weighted false discovery rate (wFDR) procedure to assess genome-wide significance.

**Figure 1.**
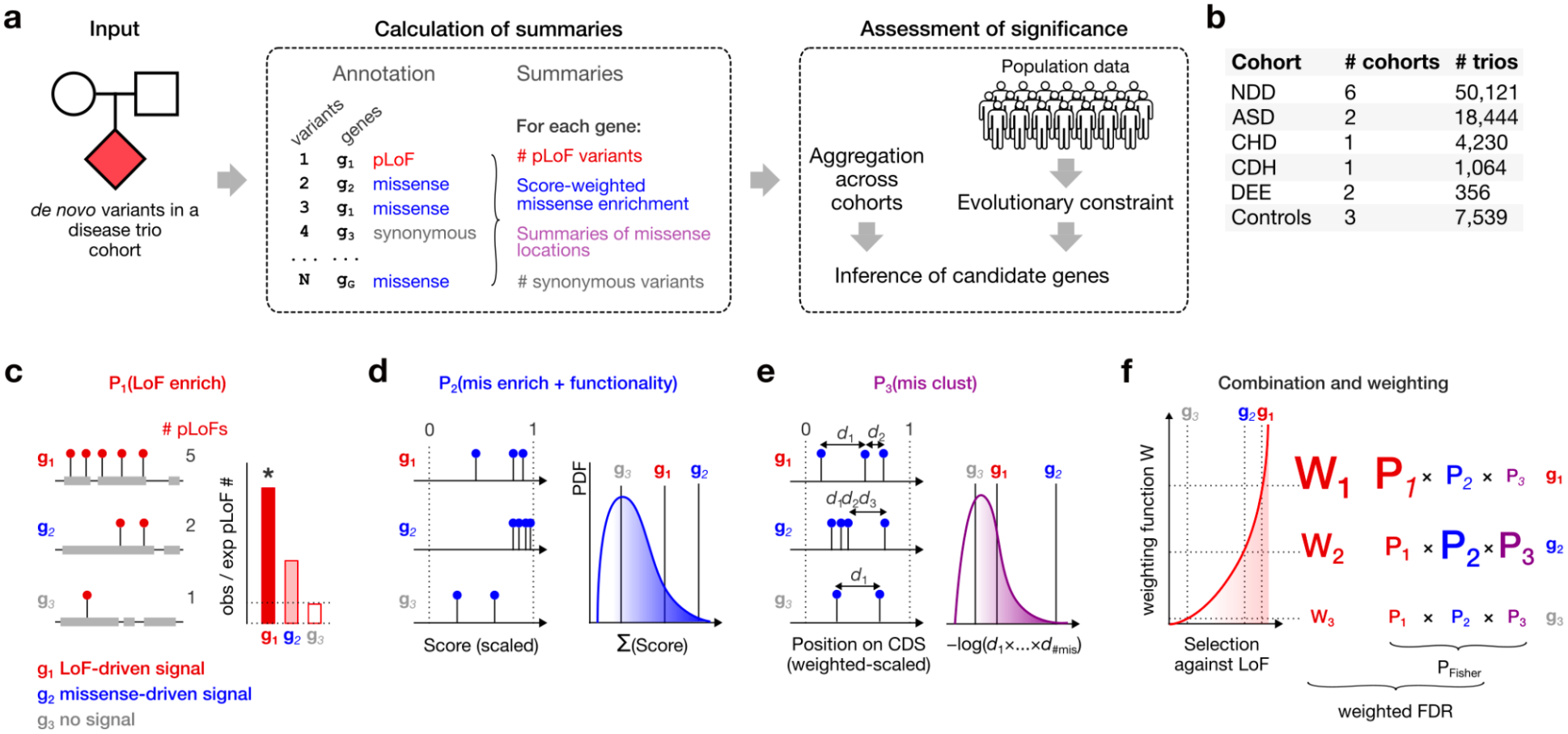
ASCEND framework and analyzed cohorts. **(a)** *De novo* variants from disease-trio cohorts are annotated and converted into gene-level summaries: predicted loss-of-function (pLoF) counts, missense functional-score summaries, and mutation-rate-scaled missense positions. Synonymous variants inform mutation-rate scaling and checks for technical artefacts. Summaries are aggregated across cohorts for gene-level inference, incorporating evolutionary constraint estimated from population data. **(b)** Numbers of cohorts and trios in each disease group and unaffected controls. **(c-e)** Three statistical components for toy-example genes, g_1_, g_2_ and g_3_, representing pLoF-driven, missense-driven and no detectable signal, respectively. **(c)** Observed pLoF counts are tested for enrichment over expectations under the Roulette mutation-rate model using a Poisson test (P_1_). (**d)** Missense functional scores are transformed into mutation-rate-weighted cumulative probabilities, which are uniformly distributed under the null. Their sum, combined with a Poisson model of missense counts, jointly assesses enrichment and predicted functional impact (P_2_). **(e)** Mutation-rate-scaled missense positions yield distances between consecutive variants, whose product is used to test spatial clustering against a Gamma-approximated null distribution (P_3_). **(f)** Gene-specific weights increase with evolutionary constraint against loss-of-function variation. Component P values are combined using Fisher’s method, followed by weighted false discovery rate (wFDR) control. NDD, neurodevelopmental disorders; ASD, autism spectrum disorder; CHD, congenital heart disease; CDH, congenital diaphragmatic hernia; DEE, developmental epileptic encephalopathies. See Methods/Data for details.

Throughout, we assume that *de novo* variants follow the background mutation rate model under the null. This assumption can be violated by biological processes influencing *de novo* variant frequencies independently of disease ascertainment. In particular, drivers of clonal expansions in spermatogonia (CES)^31–33^ and clonal haematopoiesis of indeterminate potential (CHIP)^34^ are poorly captured by existing mutation rate models and may lead to spurious enrichment. To mitigate this effect, we excluded known CES and CHIP driver genes, as well as genes showing nominally significant enrichment of pLoF or missense variants in sperm NanoSeq data suggestive of CES (P < 0.05)^32^.

Technical factors, particularly duplicate participants and non-uniform sequencing coverage across positions, can also lead to deviations from the assumed mutation rate model. To distinguish these effects from disease ascertainment, we use synonymous variants, which are not expected to be enriched in disease cohorts. ASCEND reports per-gene synonymous variant counts and implements gene- and variant-level tests assessing the concordance of observed synonymous counts with expectations under the Roulette mutation rate model^35^. These tests are able to detect minor (∼0.1%) proportions of duplicates in the analyzed samples (Suppl. Tab. S23) and identify deviations in position-specific sequencing coverage that could influence calibration of the method (Supplementary Text S2). In the analyzed datasets, we observed no significant deviations of counts of synonymous variants from the Poisson expectation at either the variant or the gene level (Extended Data Figure 1, Suppl. Tab. S23).

We evaluated the statistical calibration of ASCEND using three complementary sources of null variation: unaffected control trios, mutations simulated under the Roulette model, and randomly sampled rare variants (allele frequency < 0.01%) from gnomAD v4^25^. For the control data, we analyzed three non-overlapping cohorts (7,539 trios in total), both individually and through meta-analysis of their summary statistics. Across these analyses, the resulting P-value distributions were consistent with null expectations (Extended Data Figure 2; Supplementary Text S2, Supplementary Figures S1 and S2), supporting the calibration of ASCEND in both single-cohort and meta-analysis settings.

We compared ASCEND with two established methods that assess *de novo* mutation enrichment for gene discovery, DeNovoWEST^2^ and TADA^9^, using the developmental disorder dataset of Kaplanis et al. (2020). Across seven reference sets of established disease genes, ASCEND consistently achieved higher average precision (AP) than either method (ΔAP 1.8-4.5% for comparison with TADA; ΔAP 3.1-7.1% for comparison with DeNovoWEST), with paired bootstrap comparisons supporting significant improvement (Extended Data Figure 3, Supplementary Table S25). Under significance criteria recommended for each method, ASCEND identified 276 autosomal genes compared with 244 identified by DeNovoWEST (Bonferroni correction), and 388 genes compared with 376 identified by TADA (1% FDR). While the results were highly concordant, genes identified exclusively by ASCEND showed comparable or greater enrichment for established disease associations than those identified exclusively by the other methods (Extended Data Figure 4). Finally, variant- and summary-statistics-based runs of ASCEND produced identical results.

### Single condition analysis

We calculated ASCEND summary statistics for *de novo* point and frameshift mutations across 74,215 deduplicated rare disease trios, including variants from 19,918 trios from the Genomics England initiative^36^, GREGoR consortium^37^, Broad Center for Mendelian Genomics (Broad CMG), Radboud University Medical Center (RUMC) and Pediatric Cardiac Genomics Consortium (PCGC)^19^ initiatives that have not been published previously. The cohorts are ascertained for neurodevelopmental diseases (NDD, 50,121 trios), autism (ASD, 18,444 trios), congenital heart disease (CHD, 4,230 trios), developmental epileptic encephalopathies (DEE, 356 trios)^38,39^, and congenital diaphragmatic hernia (CDH, 1,064 trios)^40^.

First, we focus on cohorts ascertained for neurodevelopmental disorders (NDD). Applying ASCEND to aggregated summary statistics from 50,121 trios across six NDD cohorts, and using contamination-aware weighted FDR (wFDR) (see Methods and Supplementary Text S2 for details and justification of the approach), we identified 457 genes at wFDR < 1%, of which 379 were not flagged for CES or CHIP (Fig. 2a). We did not observe any significant enrichment of *de novo* mutations in control trios in these genes (Fig. 2c).

**Figure 2.**
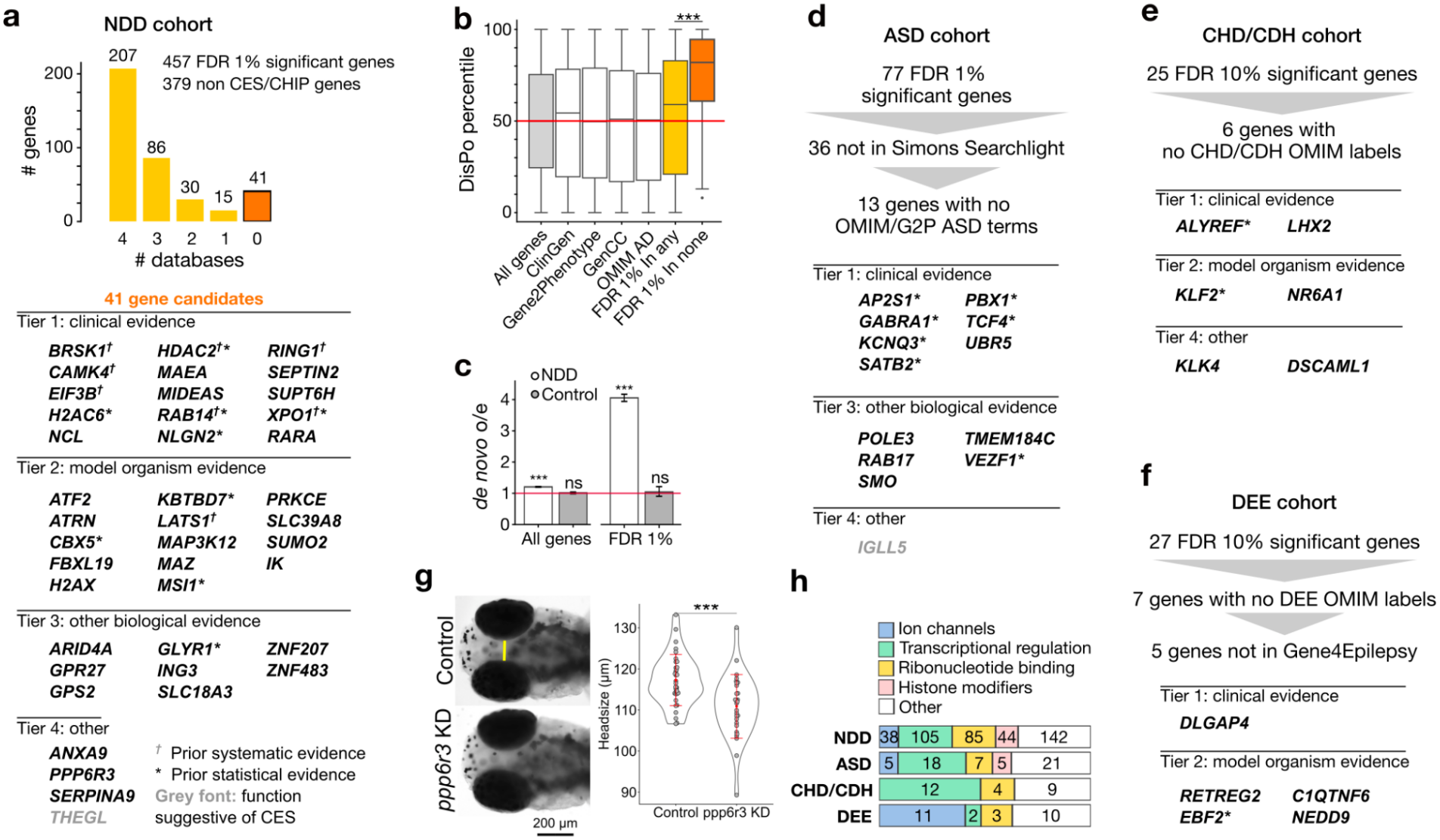
Results of single-condition analyses. **(a)** Genes significant at FDR < 1% in the NDD cohort, stratified by the number of clinical databases (OMIM, Gene2Phenotype, ClinGen, and GenCC) in which each gene is represented (top). Candidate genes are grouped into Tiers according to the strength of their supporting evidence (bottom). Genes listed in PanelApp are marked with dagger symbols (†) and genes which were identified in prior large-scale statistical studies^2^, ^8,9,40,53,54^ are marked with asterisks (*). Genes with function suggestive of their involvement in clonal expansions in spermatogonia are deemphasized with grey font. **(b)** Discovery potential (DisPo) percentile distributions for all genes together, genes from each of the four clinical databases, “known” genes (present in any of the databases) significant at FDR < 1%, and “candidate” genes (absent in all databases) significant at FDR < 1%. One-sided Mann-Whitney U test with P=5.9×10^−5^ is indicated by triple asterisks. **(c)** *De novo* enrichment in NDD (grey) and control (white) cohorts across all missense and pLoF positions for the set of all 17,962 processed genes (left) and for 379 genes significant at FDR < 1% (right). 95% Gamma confidence intervals are shown. One-sided Poisson tests for enrichment with P < 0.0001 are indicated by asterisks or with “ns” otherwise. **(d-f)** Criteria for filtering candidate genes in ASD, CHD/CDH, and DEE cohorts (top) with resulting candidate gene sets grouped into evidence-based Tiers (below). **(g)** Left panel, Dorsal views of the head of control Zebrafish larvae and larvae injected with ppp6r3 guide RNA with CRISPR-Cas9 at 5 days post-fertilization (dpf). Yellow line indicates distance between the eyes (proxy for head size). Right panel, violin plot showing the distance between the eyes of control larvae and larvae injected with *ppp6r3* guide RNA with CRISPR-Cas9 at 5 dpf. A Mann-Whitney test was carried out between the two conditions (p=2.2×10^−11^). Scale bars, 200 μm. **(h)** Functional annotations of significant genes across disease cohorts. Genes were grouped into four broad categories, with remaining genes classified as “other”.

We then assessed the presence of these genes in four curated clinical databases: ClinGen^41^, GenCC^42^, OMIM^24^ and Gene2Phenotype^43^. Despite some discrepancies among databases (Extended Data Fig. 6), the majority (293) of identified genes were represented in at least three of the four, supporting the validity of the detected signal (Fig. 2a). We defined candidate genes as those lacking established autosomal dominant disease associations in all four databases, yielding 41 candidates. This criterion was chosen because these databases apply systematic curation procedures that rely heavily on clinical and phenotypic evidence, providing a largely complementary reference for assessing the novelty of our statistical findings. No *de novo* variants were observed in control trios in this gene set.

To further assess the novelty of candidate NDD genes, we examined their Discovery Potential (DisPo), a metric that quantifies the discrepancy between loss-of-function constraint and large language model (LLM)-derived evidence from the literature linking loss-of-function variants in a gene to Mendelian disease^25^. High DisPo values identify genes that are strongly constrained against loss-of-function variation despite limited evidence for loss-of-function-mediated Mendelian disease. As expected, established NDD genes showed DisPo distributions centered near the genome-wide expectation (median 49.6–51%; Fig. 2b). The same was true for the 338 genes significant at FDR < 1% and present in at least one database (median 58.9%). In contrast, novel candidate genes exhibited substantially higher DisPo values (median 81.9%), consistent with a marked excess of constrained genes that remain poorly characterized as causes of Mendelian disease.

Next, we performed gene-level validation of the resulting set of candidate NDD genes in order to assign them into one of four evidence-based groups: (Tier 1) those with clinical evidence for involvement in dominant conditions associated with NDDs, (Tier 2) genes with no clinical evidence, but supported by vertebrate model organism genetics, (Tier 3) genes supported by other biological evidence, such as invertebrate model organism genetics, cell-based experiments, and pathway membership, and (Tier 4) genes with no direct supporting evidence. We used a multifaceted validation scheme incorporating manual literature review by clinical experts, similarity of clinical presentations among heterozygous carriers of variants in the focal genes, comparison of human and model organism phenotypes, and evaluation of patient phenotypes obtained through GeneMatcher^44^. In addition, we used an LLM-based literature assessment pipeline building on PEPPER-LLM^25^ and PESTO^45^, which integrates evidence from PubMed (abstracts and, when available, full texts) and 43,420 abstracts accepted to the American Society of Human Genetics (ASHG) annual meetings, generating per-gene assessments across the three evidence classes considered (Supplementary Tables S12–S15). These assessments served as a complement to manual literature review. Finally, we flagged genes included in PanelApp^46^, supported by prior statistical studies and genes with functions suggestive of their involvement in clonal expansions (however, not previously implicated)^31,47^.

Among the 41 candidate findings, 15 were supported by clinical evidence (Tier 1), most commonly published cases with similar phenotypes in individuals carrying variants in the same gene. Fourteen genes lacked direct clinical evidence but were supported by vertebrate model-organism experiments showing phenotypes concordant with broad NDD presentations (Tier 2). Eight genes were supported by other biological evidence (Tier 3), including non-vertebrate model systems, cell-based experiments, pathway membership or gene function relevant to neurodevelopment. Of the four remaining genes without direct supporting evidence, one had features suggestive of clonal expansion in spermatogonia (CES). Per-gene results of manual validation are presented in Supplementary Text S1, and candidate genes stratified by evidence tier are shown in Fig. 2a. We assessed the effects of disrupting three candidate non-Tier 2 genes in zebrafish. CRISPR-mediated disruption of *ppp6r3* (Tier 4; Fig. 2g), *maea* (Tier 1) and *arid4a* (Tier 3; Extended Data Fig. 10) resulted in microcephaly in F0 zebrafish larvae at 5 days post-fertilization, supporting a role for all three genes in neurodevelopment.

Because the four clinical databases used above do not consistently capture phenotype-specific annotations, particularly for more narrowly defined conditions, we updated our criteria for designating novel candidates in cohorts ascertained for more specific phenotypes (ASD, CHD, CDH, and DEE). For ASD, we required candidate novel genes to lack autism-related annotations in OMIM and Gene2Phenotype and not be listed in Simons Searchlight^48^. This resulted in 13 candidate genes (Fig. 2d).

The ASD analysis of a meta-cohort of 18,444 trios identified enrichment of *de novo* missense variants in *KCNQ3*, which encodes the Kv7.3 subunit of neuronal voltage-gated potassium channels. Gain-of-function *KCNQ3* variants have previously been reported in individuals with developmental delay, severe speech impairment, and autistic features, including patients with diagnosed ASD^49^. Functional studies have demonstrated altered channel gating and increased potassium currents for several ASD-associated missense variants (Supplementary Text S1).

Given the substantial comorbidity between CHD and CDH^50^, we performed a joint enrichment analysis of 4,230 PCGC CHD trios and 1,064 CDH trios from Qiao et al^40^. Because CHD and CDH represent more specific clinical entities than NDD and ASD, candidate gene-phenotype associations can be evaluated against more narrowly defined clinical presentations. In addition, the detailed phenotypic annotations available in PCGC enable a more informative assessment of phenotypic consistency among individuals carrying variants in the same gene. Taken together, these factors strengthen downstream validation, allowing for a more permissive FDR threshold of 10% (Fig. 2e). Candidate genes were defined as those lacking CHD- or CDH-related annotations in OMIM (Supplementary Table S21), yielding six genes which were subsequently evaluated (Fig. 2e).

*DSCAML1* encodes a transmembrane protein involved in cell adhesion and neuronal differentiation and is depleted of both missense and loss-of-function variation in the general population^25^. In the CHD cohort, three participants had *de novo* missense variants that were predicted to be damaging by REVEL (score > 0.5). Two of the three participants had neurodevelopmental conditions, while the third was under 2 years of age at the time of their last neurodevelopmental assessment but was receiving early intervention services. A GeneMatcher^44^ query led to the identification of an additional 11 individuals with rare predicted damaging variants in *DSCAML1* defined by REVEL score > 0.5. Two of those individuals had both CHD and neurodevelopmental diagnoses. Between our cohort and the GeneMatcher cases, all individuals with CHD had predicted damaging *de novo* missense variants in *DSCAML1*. These patients had a variety of CHD types, including isolated atrial septal defect, hypoplastic left heart syndrome, and transposition of the great arteries. In contrast, there were an additional 13 individuals with rare, missense *DSCAML1* variants with benign effect predictions (REVEL scores < 0.5), of whom only one had CHD. Six individuals from GeneMatcher had pLoF variants in *DSCAML1*, four of which were *de novo* and two with unknown inheritance; none of the participants with pLoF variants were reported to have CHD, indicating that the presentation depends on the variant annotation (Supplementary Text S1).

Similarly, for developmental and epileptic encephalopathies (DEE), the relatively specific clinical presentation enables more reliable validation of candidate gene–phenotype associations, motivating the use of a 10% FDR threshold. Among the 27 genes significant at this threshold, five lacked DEE-related annotations in OMIM as well as DEE-related Genes4Epilepsy^51^ entries and were assessed using the same validation framework described above (Fig. 2f).

*DLGAP4,* a Tier 1 candidate gene with two *de novo* variants in the DEE cohort, encodes a postsynaptic scaffold protein previously implicated in neurodevelopmental phenotypes. In the literature, an individual with subcortical heterotopia (associated with seizure phenotypes) and an EML1-like cortical malformation phenotype carrying a *de novo DLGAP4* variant was described^52^. Wild-type, but not the patient-derived mutant gene, rescued the cortical knockdown phenotype in a mouse model^52^.

Finally, we compared the functional profiles of significant genes across conditions. We identified four broad functional categories enriched among significant NDD genes that together accounted for a substantial proportion of the NDD signal (Methods): ion channels, transcriptional regulators, ribonucleotide-binding proteins and histone modifiers. The categories were also selected to provide a near-mutually exclusive functional classification, mostly assigning each gene to a single predominant functional class. Remaining genes were classified as “other” (Fig. 2h). Overall, functional-category distributions were broadly similar across conditions, with two notable exceptions. The CHD/CDH gene list showed an overrepresentation of transcriptional regulators relative to NDD (Fisher’s exact test, P = 0.0152), consistent with disruption of developmental regulatory programs contributing to congenital structural malformations. Similarly, the DEE gene list showed a marked overrepresentation of ion channels (Fisher’s exact test, P = 2.36×10^−5^), consistent with the established role of ion-channel dysfunction in epilepsy and neuronal excitability.

### Identification of pleiotropic genes

NDD and each of the other conditions included in this study are known to share genetic architecture with multiple pleiotropic genes causing complex presentations^7–9,17,19,40,55^. Thus, for pleiotropic genes, discovery power may be enhanced by an analysis across cohorts. We leveraged the relatively large sample size of the NDD cohort to identify additional genes in the smaller, “secondary” ASD, CHD/CDH, and DEE cohorts.

To evaluate the potential of this cross-cohort analysis strategy and to quantify shared etiology, we estimated the fraction of ASD, CHD/CDH and DEE genes that also cause NDD. We fitted a mixture model to exome-wide pLoF enrichment across all genes in the NDD cohort and each secondary cohort. For genes enriched in a given secondary cohort, we estimated the exome-wide probability that they are also enriched in NDD. This analysis suggests that 75% to 95% of genes with pLoF enrichment in secondary cohorts are also involved in NDD (Fig. 3a, Suppl. Text S3). Consistent with these estimates, we observed substantial overlap between genes associated with NDD and the secondary phenotypes in OMIM^24^ (Fig. 3b).

**Figure 3.**
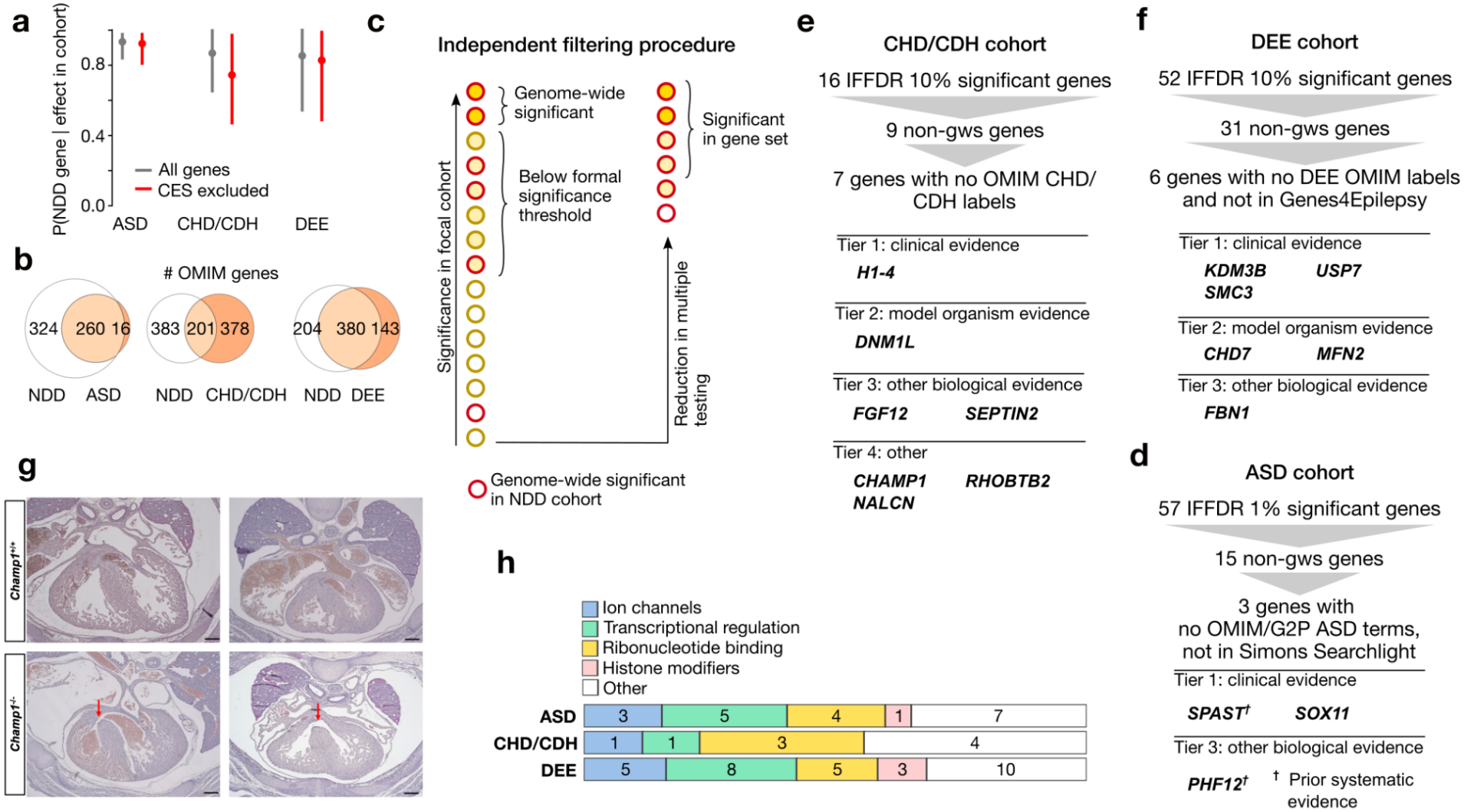
Joint analyses with the NDD cohort. **(a)** Estimated probability that a gene showing *de novo* enrichment of pLoF variants in a secondary cohort also shows enrichment in NDD. Estimates were obtained using pLoF variants, which represent a more functionally homogeneous class than missense variants and are less likely to reflect distinct disease mechanisms within the same gene. Points indicate posterior means and error bars denote 95% credible intervals (Supplementary Text S2). Excluding genes implicated in clonal expansions in spermatogonia (CES) had only a minor effect on the estimates. **(b)** Overlap between autosomal dominant genes annotated in OMIM with NDD-related and secondary-condition-related phenotypes. **(c)** Schematic of the independent filtering procedure. Genes are first filtered based on genome-wide significance in the NDD cohort, which reduces the multiple testing burden in the secondary cohort, followed by FDR control applied to the restricted set. **(d-f)** Results of independent filtering FDR (IFFDR) procedure in ASD, CHD/CDH, and DEE cohorts, including numbers of significant genes and resulting candidate gene sets. **(g)** Hematoxylin & eosin cardiac histology from E16.5 *Champ1^−^*^/−^ embryos (bottom) and *Champ1*^+/+^ littermate controls (top). Red arrows point at a membranous ventricular septal defect. Scale bars, 200 μm. **(h)** Functional annotations of IFFDR-, but not genome-wide significant genes across disease cohorts. Genes were grouped into four broad categories, with remaining genes classified as “other”.

To combine information across conditions, we used an independent filtering strategy^56^. Specifically, we restricted hypothesis testing in each secondary cohort to genes that were significant in the NDD cohort (Methods). Because enrichment signals for non-disease genes are independent across cohorts, this approach maintains valid control of false discoveries while reducing the multiple testing burden by approximately 50-fold, substantially increasing power to detect associations in the smaller, secondary cohorts. For disease genes with shared etiology, true associations in the secondary cohort are likely to be retained after filtering. From the perspective of NDD, the resulting associations represent phenotypic expansions; from the perspective of the secondary cohorts, they represent gene discoveries.

Applying this independent filtering strategy, we identified three candidate genes for ASD, seven for CHD/CDH and six for DEE. Functional profiles of these identified gene sets were similar to the ones of genome-wide significant genes (Fig. 3h). One of the CHD/CDH candidates, *CHAMP1,* encodes a single-exon zinc finger protein involved in cell division and DNA repair. *CHAMP1* has never been associated with CHD, but has been curated by the ClinGen Intellectual Disability and Autism Expert Panel to be definitively associated with an autosomal dominant complex NDD characterized by developmental delay, intellectual disability, hypotonia, and congenital facial variations. All variants included in the ClinGen curation were nonsense variants. In the PCGC cohort of CHD patients, there were two *de novo* missense variants and one *de novo* nonsense variant reported. The participant with the nonsense variant had tetralogy of Fallot with pulmonary atresia along with NDD symptoms, including autism spectrum disorder, attention deficit hyperactivity disorder, intellectual disability, speech impairment, learning disability and anxiety. The participants with missense variants both had hypoplastic right heart syndrome with pulmonary stenosis or atresia, but with no neurodevelopmental diagnoses reported at ages 1 and 6 years of age, respectively. *Champ1* mouse knockouts demonstrate CHD with high penetrance (10/16 vs 0/12 in controls, p=0.0009, Fig. 3g, Extended Data Figure 7). Perimembranous ventricular septal defect was the most common structural cardiac anomaly (6/16), followed by muscular ventricular septal defect and double outlet right ventricle with overriding aorta (3/16 each). One mouse had a right sided aortic arch.

### Diagnostic statistics

Observation of a highly penetrant pathogenic variant in a patient is generally considered strong evidence supporting the associated diagnosis^4,57^. In contrast, observation of incompletely penetrant variants is considered weaker evidence and requires further investigation into whether the patient’s presentation matches the variant’s associated phenotypes ^29,58^. Caution is warranted when interpreting the causal impact of an incompletely penetrant variant, as a patient’s observed symptoms may be unrelated to the variant, despite the variant’s known pathogenicity.

Here, we quantify the diagnostic value of observing a *de novo* variant in a patient with a nonspecific presentation. Consider a variant observed in a gene associated with specific condition *A*, where the patient’s presentation is insufficient to distinguish *A* from a broader class of conditions *D* which includes *A*. We define the diagnostic causal probability (DCP) as the probability that a patient ascertained for *D,* who carries a variant associated with *A*, truly has condition *A* (Fig. 4a). Equivalently, DCP is the probability that the observed variant is causally responsible for that patient’s specific presentation, conditional on the broader phenotype (Supplementary Text S3).

**Figure 4.**
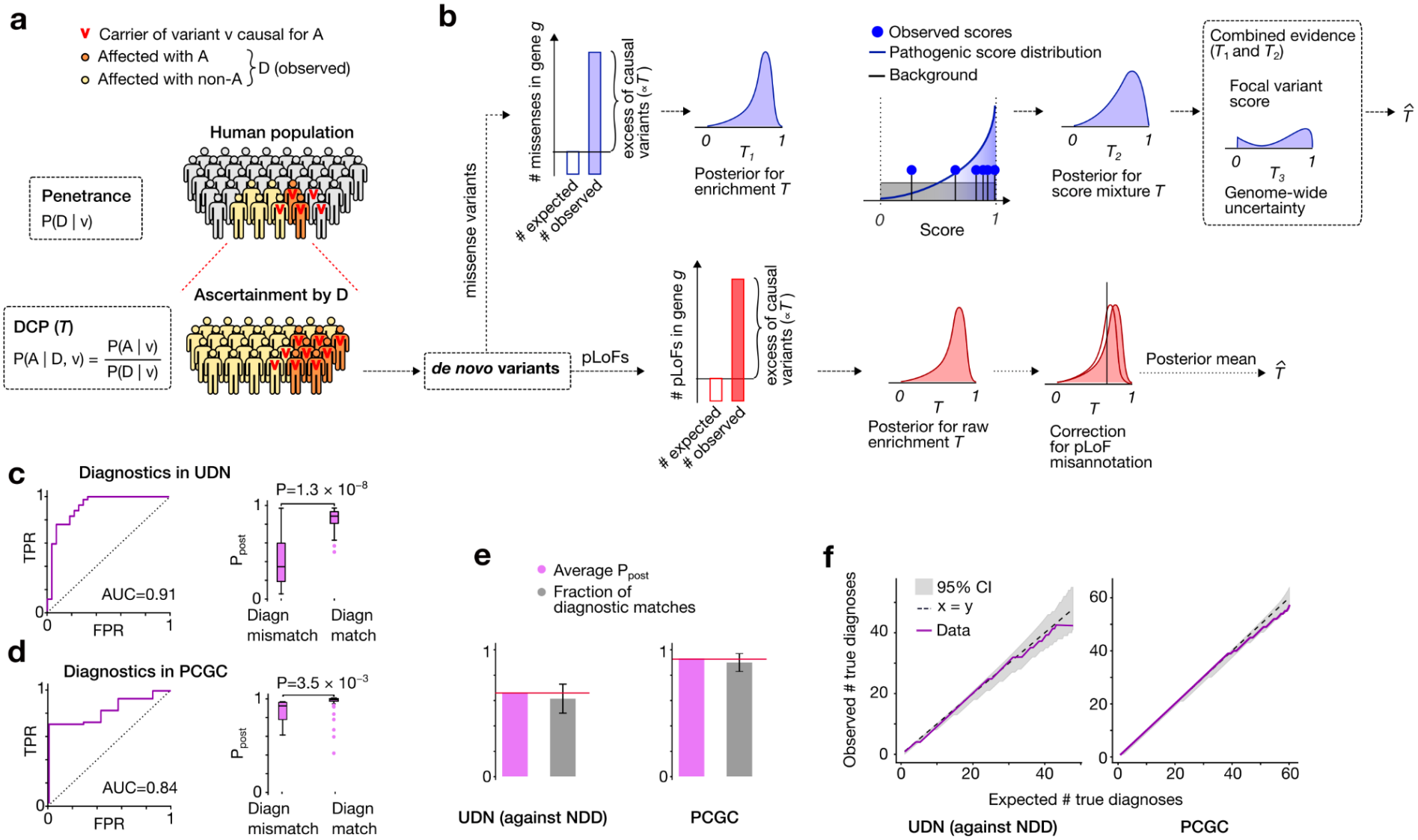
Diagnostic causal probability (DCP) and its inference. **(a)** Conceptual distinction between penetrance and DCP. In the general population, variant *v* can cause condition *A*, whereas individuals are ascertained for a broader phenotype *D* that includes *A*. Penetrance is then P(*D* | *v*); DCP is P(*A* | *D*, *v*) = P(*A* | *v*)/P(*D* | *v*). **(b)** Schematic of DCP inference from *de novo* variants. For predicted loss-of-function (pLoF) variants (bottom), observed counts are compared with mutational expectations to infer a posterior distribution of the causal fraction; this is adjusted for possible pLoF misannotation, and its posterior mean gives the DCP estimate. For missense variants (top), enrichment provides a posterior for the causal fraction (*T_1_*), and observed functional scores are modeled as a mixture of pathogenic and background distributions (*T_2_*). These sources of evidence are combined with genome-wide information on uncertainty in missense effects (*T_3_*) to obtain a variant-specific DCP estimate. **(c)** Performance of DCP estimates in the UDN cohort (LOFTEE^63^ predictions of pLoFs, REVEL missense scores). Receiver operating characteristic (ROC) curve (left) and comparison of DCP values for diagnostic matches and mismatches (right). **(d)** Performance of DCP estimates in the PCGC cohort, shown as in (c). **(e)** Calibration of DCP estimates. The mean of posterior DCP estimates is compared to the observed fraction of diagnostic matches. **(f)** Partial sums of sorted DCP estimates (expected counts of true diagnoses) compared to the observed numbers of true diagnoses. 95% confidence intervals on the DCP-derived counts are shown.

For example, an infant presenting with hypotonia and feeding difficulties may be found to carry a variant in *USP7*, a gene associated with Hao-Fountain syndrome. The patient may or may not have a specific syndrome, as these symptoms can arise from other causes within the broader neuromuscular and neurodevelopmental spectrum, the variant alone does not establish the diagnosis. In this setting, DCP can be interpreted as the probability that the patient has Hao-Fountain syndrome.

Intuitively, DCP is determined by two factors: (i) the penetrance of the observed variant and (ii) the prevalence of the broader class of conditions *D*. Under complete penetrance, every individual carrying a causal variant develops condition *A*. Conversely, under partial penetrance, an individual may carry the variant while exhibiting symptoms of *D* for unrelated reasons. If *D* is rare, the observation of both *D* and the variant causal for the specific form of *D* is highly informative for the diagnosis; whereas if *D* is common, this same observation is less compelling. Conversely, if *D* is maximally non-specific, DCP reduces to just the penetrance of the variant. This intuition underlies existing clinical guidelines, which require larger amounts of specific phenotypic evidence when interpreting incompletely penetrant variants.

We formalized this intuition in ASCEND-Diag, a diagnostic statistic that integrates multiple lines of evidence to estimate DCP (Fig. 4b). We first leverage enrichment of *de novo* variants relative to mutational expectation in cohorts ascertained for rare conditions. Conceptually, observed *de novo* variants consist of two classes: (i) variants that are causally responsible for the specific condition *A* within *D*, and (ii) variants observed in individuals ascertained for *D* whose clinical presentation is unrelated to the variant. The background mutation rate model provides the expected number of non-causal variants, while enrichment above this expectation informs the proportion attributable to disease. DCP is estimated as the proportion of observed variants belonging to the first class (Supplementary Text S3). For pLoF variants, we additionally account for potential annotation errors.

Predicted impact scores for missense variants in a given gene provide additional information by capturing heterogeneity in their functional impact. Under our assumptions, observed missense impact scores are sampled from two distributions: one for pathogenic variants, and one for background variants. We considered three missense impact scores, AlphaMissense^59^, REVEL^60^, and PrimateAI-3D^61^. We transformed functional scores into within-gene mutation-rate-weighted quantiles, which follow a uniform distribution under the background mutation model. Using their distributions for ClinVar pathogenic versus background variants^62^, we modeled observed missense scores as a mixture of these two components. The mixture proportion estimates the overall contribution of pathogenic variants, while the functional score of an individual variant further informs its probability of belonging to the pathogenic component, yielding a variant-specific DCP estimate (Fig. 4b). Finally, we incorporate the genome-wide distribution of DCP estimates to account for heterogeneity in missense effects and prediction accuracy across genes^26^.

We further assessed the robustness of our DCP estimates to misspecification of the fraction of technical errors and the prevalence of D. As the estimates were generally biased by only 1-3% even under severe misspecification of these parameters, we conclude that the inferred values are largely insensitive to violations of these model assumptions (Supplementary Text S3). A somewhat greater bias (∼5-10%) was observed due to the winner’s curse when genes were selected for significance using the same cohort from which DCP was estimated. We therefore recommend using an independently established set of disease-associated genes for DCP interpretation whenever possible.

We relied on detailed phenotypic annotations in the Undiagnosed Diseases Network (UDN) cohort to assess the ability of ASCEND-Diag to distinguish clinically validated, diagnostic pathogenic variants in genes associated with NDD at FDR < 1% from background variants (Fig. 2a). We observed a strong separation between DCP estimates for diagnostic matches and mismatches (Mann-Whitney U *P* = 1.3 × 10⁻⁸, AUC = 0.91) (Fig. 4c, Extended Data Figure 8). We applied the same analysis to the PCGC cohort of CHD patients. Because the PCGC cohort is smaller than the reference NDD cohort (4,230 vs. 31,065 trios) and because the contribution of *de novo* variants to CHD is lower than in NDD (∼15% vs. ∼50%), this represents a substantially more stringent test of the method. Still, we observed a significant difference between DCP values for diagnostic matches and mismatches (*P* = 3.5 × 10^−3^, AUC = 0.84) (Fig. 4d).

Finally, we assess if our DCP estimates match the observed frequencies of correct diagnoses. We found no significant differences between DCP-estimated and observed diagnostic frequencies across the full range of DCP values (Fig. 4f), indicating good calibration. The mean predicted DCP in both the UDN and PCGC cohorts did not differ significantly from the overall fraction of correct diagnoses (Fig. 4e).

We implemented this framework as an accompanying web server to support variant-level interpretation. For all possible SNVs in genes included in the analysis, the server provides posterior estimates of DCP across four broad disease categories: NDD, ASD, CHD and DEE, making the statistic directly accessible for the broader community: https://sunyaevlab.connect.hms.harvard.edu/ascend-diag/.

## Discussion

Analysis of *de novo* variation in disease trios provides a powerful statistical framework for nominating disease-causing genes. Coupled with accurate mutation rate models, enrichment-based tests control false positives while maximizing discovery power^2,6,15^. Current frameworks for assessing candidate gene validity, including those used in standardized clinical curation procedures (such as ClinGen), often incorporate genetic evidence through *ad hoc* predefined thresholds, such as requiring a certain number of unrelated individuals affected by similar conditions to have variants in the same gene^57^. As trio-sequencing initiatives continue to grow in size and scope, it becomes increasingly feasible to complement these rules with calibrated statistical evidence.

The criterion we used to designate novel gene candidates was based on the absence of systematic evidence for disease association in curated clinical databases. Nevertheless, for a large fraction of associations (31 out of 81), we identified published clinical evidence implicating them in related disorders (Figs. 2 and 3). While some of these findings may reflect delays in database curation, in most cases the available evidence remains insufficient to satisfy the criteria required by current clinical gene curation frameworks (Supplementary Text S1). We therefore regard these reports as independent support for the identified statistical associations rather than as definitive evidence of gene–disease association.

For the remaining 50 candidate associations, no prior clinical evidence could be identified, with 27 also lacking supporting model organism phenotypes. In some cases, this may reflect limited prior characterization rather than false-positive statistical findings, as illustrated by our experimental assessment of lower-tier candidates. For example, disruption of *arid4a* (Tier 3) and *ppp6r3* (Tier 4) in zebrafish resulted in microcephaly, supporting a role for both genes in neurodevelopment (Fig. 2g and Extended Data Fig. 10). Similarly, to the best of our knowledge, no evidence linking *CHAMP1* with CHD has been published, placing this association in Tier 4. However, histological analysis of *Champ1* knockout mice revealed multiple cardiac malformations broadly consistent with those observed in affected individuals, providing orthogonal support for the proposed association (Fig. 3g and Extended Data Fig. 7).

ASCEND combines evidence from pLoF enrichment, missense functional effects and spatial clustering using Fisher’s method, avoiding the need to specify a joint alternative model. Although this approach may be less powerful than a correctly specified likelihood-based test, it can accommodate heterogeneous disease architectures. In principle, the P-value combination framework could also incorporate additional sources of evidence, such as burden or transmission tests, which are currently unavailable in ASCEND. When such data are available, alternative approaches such as TADA, which also support summary-statistics-based analyses and explicitly integrate these sources of evidence, may offer greater statistical power for gene discovery.

Several technical limitations of ASCEND arise from its reliance on the accuracy of the assumed mutation rate model. To detect potential violations of this assumption, ASCEND implements sensitive variant- and gene-level summary-statistics-based diagnostics using synonymous variants, which are expected to follow the background mutation rate model. These diagnostics identify unmodelled variant recurrence using deviations of observed counts from mutational expectation, providing means to assess, in particular, participant duplication and non-uniform sequencing coverage.

Duplicated participants introduce dependencies among observed variants and can inflate the false discovery rate (FDR) across all statistical components of ASCEND (Supplementary Text S2). As the synonymous variant diagnostics cannot guarantee the complete absence of duplicates, we applied both metadata-based deduplication and conservative variant-level deduplication wherever individual variant data were available. The latter, however, is not feasible for analyses relying exclusively on gene level summary statistics. Another potential source of bias is non-uniform sequencing coverage. We found that differences in coverage between cohorts had no effect on statistical calibration, whereas variation across genomic positions could introduce bias (Supplementary Text S2). Such deviations can also be detected using the synonymous-variant diagnostics, and we observed no evidence of substantial mutation rate misspecification in the studied cohorts. Finally, biological processes such as clonal expansions in spermatogonia (CES) and clonal haematopoiesis (CHIP) are poorly described by all current mutation rate models. We therefore conservatively excluded genes implicated in these processes, which also reduces the dependencies among sequenced siblings arising due to clonal processes in paternal germline. As more data become available to quantify the effects of CES and CHIP^32,34^, it should become possible to incorporate these effects into mutation rate estimates. The current implementation of ASCEND can readily accommodate such corrections.

Our results show that pervasive pleiotropy of large-effect variants can be used for gene discovery. By using the large NDD cohort as a high-powered reference, we identified candidate associations in cohorts ascertained for non-NDD phenotypes. In practice, these associations often correspond to known NDD genes for which the secondary-cohort signal supports a statistics-guided phenotypic expansion. Thus, we provide a formal statistical framework for phenotypic expansion, which may supplement purely qualitative aggregation of case reports with tests against an explicit null model^27^. A caveat is that diagnostic misclassification or comorbidity may lead to incorrect attribution of gene associations to particular phenotypes. To account for this bias, individual gene findings require independent clinical or biological validation, which we obtained for most of our candidates.

Our estimates of diagnostic causal probability (DCP) reflect the probability that an observed *de novo* variant is causally responsible for a patient’s specific condition given a broader clinical presentation. This provides an interpretable measure of the evidence contributed by the variant itself, complementing phenotype-based clinical assessment. Beyond individual diagnosis, DCP can inform studies characterizing phenotypes of specific syndromes by estimating the fraction of phenotypes that should not be attributed to the focal syndrome. Furthermore, because DCP is variant-specific and separates diagnostic matches from mismatches (Fig. 4cd), it provides a principled way to evaluate case inclusion in syndrome-specific series.

Assumptions about ascertainment and trait architecture influence the interpretation of DCP. In particular, the framework assumes that, within a broad phenotype, specific syndromes are ascertained approximately in proportion to their population prevalence. As a result, ASCEND-Diag cannot be trained on cohorts with explicit phenotypic or diagnostic ascertainment biases. A second limitation is that DCP assumes that the broad phenotype comprises conditions caused by individually rare factors. If a common factor contributes a large fraction of the broad phenotype, DCP estimates may be biased downward, rendering them conservative (Supplementary Text S3). DCP estimates also depend on the prevalence of the broad phenotype. Sensitivity analyses indicate that the effects of misspecification increase with phenotype prevalence. However, the prevalence of more common conditions can generally be estimated with greater precision, partially offsetting the increased sensitivity.

DCP estimates should be considered as effectively marginalized over some diagnostically relevant characteristics, including environmental factors, genetic background, sex and other modifiers of penetrance. They also do not fully capture differences in the effects of variants within the same gene, and incorporating such information along with the observed symptoms may greatly improve the informativeness of DCP estimates. Thus, DCP should be interpreted as a variant- and broad-phenotype-specific measure of diagnostic evidence rather than a substitute for a full clinical diagnosis.

Our approach provides the first end-to-end quantitative framework that unifies the complementary goals of disease gene discovery and diagnostic variant interpretation by using *de novo* variant data. As trio sequencing becomes more available and the increasing number of rare disease initiatives continue to grow in size, it becomes more and more important to develop strategies for joint analyses across initiatives and across phenotypes.

## Data Availability

See the main manuscript file

https://github.com/hms-dbmi/ASCEND

https://sunyaevlab.connect.hms.harvard.edu/ascend-diag/

https://doi.org/10.5281/zenodo.24671071

## Acknowledgments

We thank Prof. Vladimir Seplyarskiy, Dr. Prathitha Kar and Dr. Kyle Satterstrom for helpful discussions and comments on the manuscript. This work was supported by NIH grants 5U01HG012009, 5R35GM127131 and 5R01MH101244 to S.R.S.; NIH grant 2R01HD098458 to D.A.S.; NIH/NHGRI GREGoR Consortium funding: U01HG011758, U01HG011755, U01HG011762, U01HG011745, U01HG011744 and U24HG011746. Broad CMG funding UM1HG008900. The content is solely the responsibility of the authors and does not necessarily represent the official views of the National Institutes of Health.

This work was also funded by Agence Nationale de la Recherche under the projects ANR-22-CE12-0011 and Fondation de France (WB-2022–45 868) (C.G.). This work of the Interdisciplinary Thematic Institute IMCBio+, as part of the ITI 2021–2028 program of the University of Strasbourg, CNRS and Inserm, was supported by IdEx Unistra (ANR-10-IDEX-0002), and EUR IMCBio (ANR-17-EURE-0023) under the framework of the France 2030 Program. This work was funded by ANR (ANR-10-LABX-0030-INRT and ANR-10-IDEX-0002–02). C.G. is a permanent INSERM investigator. G.H. is a postdoctoral fellow supported by ANR-10-LABX-0030-INRT funds. We thank the IGBMC Zebrafish Facility, in particular Sandrine Geschier for maintenance and care of the zebrafish lines.

We gratefully acknowledge the participants of the National Genomic Research Library (NGRL), whose contributions made this research possible. Secure access to the NGRL under project ID 1167 was provided by Genomics England, which delivers the NGRL in partnership with NHS England, and is wholly owned by the UK Department of Health and Social Care. The NGRL contains participants’ health data collected by the NHS as part of their care, along with samples and data from their participation in research, for which fully informed consent has been obtained. This includes genomic and clinical data provided through the NHS Genomic Medicine Service, as well as data obtained through research studies, including the 100,000 Genomes Project and the Generation Study, both of which are delivered in partnership with the NHS, and from other research cohorts involving external collaborators.

## Data availability statement

Source code for ASCEND, including the command-line tool, ASCEND-Diag scripts, documentation, and example files along with the code which may be used to reproduce the analyses presented here, is available at https://github.com/hms-dbmi/ASCEND. Reference files required to run ASCEND, precomputed gene-level results, and genome-wide ASCEND-Diag diagnostic causal probability (DCP) estimates are available on Zenodo at https://zenodo.org/records/24881047. Supplementary tables provide cohort-level metadata, gene lists, CES/CHIP filters, cohort-specific results and summary statistics, LLM-based curation summaries, control analyses, and mouse knockout phenotype summaries. The LLM curation agent code is available at https://github.com/jeremyguez/ndd_agent. The interactive ASCEND-Diag browser is available at https://sunyaevlab.connect.hms.harvard.edu/ascend-diag/. Additional scripts used to generate specific figures are available upon request. The index of the 43,420 ASHG abstracts used for literature curation is available on Zenodo (https://doi.org/10.5281/zenodo.24671071); abstract texts are available from the ASHG abstract archive.

Data from the National Genomic Research Library (NGRL) used in this research are available within the secure Genomics England Research Environment. Access to NGRL data is restricted to adhere to consent requirements and protect participant privacy. Data used in this research include *de novo* variants of participants labelled as “affected” available through the secure Genomics England Research Environment.

Access to NGRL data is provided to approved researchers who are members of the Genomics England Research Network, subject to institutional access agreements and research project approval under participant-led governance. For more information on data access, visit: https://www.genomicsengland.co.uk/research

Genomic and phenotypic data from the GREGoR consortium is available via dbGaP accession number phs003047. Additional information on accessing the data is available on the GREGoR website at https://gregorconsortium.org/data. Genomic and phenotypic data from the Broad CMG is available via dbGaP accession number phs001272.

Data provided by the UDN consortium was collected centrally by the UDN Data Management and Coordinating Center (independently of this work) as described in the Manual of Operations (https://undiagnosed.hms.harvard.edu/research/udn-manual-of-operations/). The deidentified genome data, transcriptome data, and corresponding phenotype data in the form of HPO terms used in this study have been deposited in the dbGaP database under accession phs001232.v5.p2 (https://www.ncbi.nlm.nih.gov/projects/gap/cgi-bin/study.cgi?study_id=phs001232.v5.p2). Genome-wide, rare SNV and indel variants and HPO codes for UDN participants included in this study are queryable in a public-facing browser (https://dbmi-bgm.github.io/udn-browser/).

## Methods

### Data

We assembled *de novo* variant datasets across five disease groups and control trios from previously published cohorts as well as additional cohorts with *de novo* variant data.

#### NDD

We constructed a neurodevelopmental disorder (NDD) meta-cohort by combining published datasets of *de novo* variants from DDD (9,858 trios) and GeneDx (18,789 trios) with summary-statistics-level data from additional cohorts: RUMC (5,283 trios, including 2,418 previously published), Genomics England (11,413 trios, deduplicated against DDD), GREGoR/Broad CMG (4,055 trios, deduplicated against GeneDx), and UDN (723 trios, deduplicated against GeneDx and GREGoR).

#### ASD

For the autism spectrum disorder (ASD) meta-cohort, we used *de novo* variants from 14,261 ASD-ascertained trios reported in Fu et al.^9^ and added variants from 4,183 trios enrolled in the MSSNG cohort^18^. Only ASD-ascertained individuals from Fu et al. were included.

#### CHD

We used exome sequencing data on *de novo* variants from 2,645 congenital heart disease (CHD) trios previously reported in Ref.^19^ and added exome sequencing data from 1,585 additional trios. We further incorporated unique variants identified through genome sequencing in a subset of these participants^64^.

#### CDH

We used a dataset of *de novo* variants from 1,064 congenital diaphragmatic hernia (CDH) trios described in Ref.^40^.

#### DEE

We aggregated published datasets of *de novo* variants from Refs.^38,39,65^ (356 trios with developmental and epileptic encephalopathy (DEE)).

#### Controls

We assembled a combined dataset of 7,539 unaffected offspring, including 5,764 from Zhou et al.^18^, 258 genetically distinct offspring from the Genome of the Netherlands^66^, and 1,517 trios from the Genome Aggregation Database (gnomAD) v4.1 *de novo* variant dataset^25^.

#### Homogeneity of enrichment signal

To assess potential systematic differences in *de novo* calling and the consistency of functional enrichment patterns across cohorts, we compared observed *de novo* enrichment for pLoF and missense variants relative to mutational expectation in each cohort (Extended Data Fig. 9). As expected, control cohorts showed no significant enrichment, whereas disease cohorts showed genome-wide enrichment of both pLoF and missense variants. Among ASD and NDD cohorts, enrichment estimates were broadly consistent within phenotype groups. The main exceptions were GREGoR/Broad CMG, UDN and Genomics England 100KGP, which showed lower pLoF enrichment than other NDD cohorts. This pattern is consistent with preferential ascertainment of molecularly unresolved individuals in these cohorts, together with the tendency of diagnostic procedures to identify more readily interpretable pLoF variants.

### Deduplication

#### Metadata-based deduplication

Using available participant metadata across cohorts, we identified and removed 1,842 duplicate participants, including individuals enrolled in multiple sequencing initiatives. For cohorts reported in hg19 coordinates, variants were mapped to hg38 using LiftOver. Additional information on cohort overlap and final sample sizes is provided in Supplementary Table S1.

#### Diagnostics for residual duplication

We implemented two complementary tests based on synonymous *de novo* variants, which are expected to follow the background mutation rate model. The variant-level test assesses deviations of per-variant synonymous counts from their Poisson expectations. The summary-statistics-level test assesses deviations of per-gene synonymous counts from their Poisson expectations. Both approaches can detect departures from the assumed mutation rate model, including those arising from duplicated participants and non-uniform sequencing coverage.

#### Variant-level deduplication

We additionally applied conservative variant-level deduplication between datasets for which participant overlap was plausible based on their country of origin. For the NDD meta-analysis, we applied this procedure between DDD and Genomics England, between GeneDx and GREGoR/Broad CMG or UDN, and between GREGoR/Broad CMG and UDN. For ASD, we deduplicated SPARK/SSC against MSSNG. For joint NDD-ASD analyses, we additionally censored recurrent variants across the NDD and ASD datasets, including their SPARK, SSC and MSSNG components. For joint NDD-CHD analyses, we applied the procedure between GeneDx and PCGC.

At the level of results, we performed leave-one-cohort-out analyses, repeating the meta-analysis while excluding each contributing cohort in turn, to assess the sensitivity of gene-level findings to individual datasets (Extended Data Fig. 5). Additional details are provided in Supplementary Tables S1 and S23.

### Variant Annotation and Quality Control

*De novo* variants were categorized into three classes based on the VEP “most severe” consequence^63^: synonymous (VEP “synonymous_variant”), missense (VEP “missense_variant”), and predicted loss-of-function (pLoF; VEP “stop_gained”, “splice_donor_variant”, “splice_acceptor_variant”, and “frameshift_variant”). The latter category included both SNVs and frameshift indels. Mutational expectations for SNVs were calculated using the Roulette mutation rate model, whereas per-gene frameshift indel mutation rates were approximated as proportional to the number of coding positions in each gene. The corresponding mutational expectations and observed counts were combined for the pLoF enrichment analysis.

Missense variants lacking AlphaMissense^59^, REVEL^60^, or PrimateAI-3D^61^ scores were excluded. pLoF variants that did not meet high-confidence criteria defined by LOFTEE^63^ were also excluded. In addition, we retained only variants with “high” or “TFBS” annotations in the Roulette-QUAL track^35^.

To mitigate false-positive findings arising from mutation rate misspecification at functional positions, including effects of clonal expansions in spermatogonia (CES) and clonal hematopoiesis (CHIP), we excluded the following sets of genes: (i) genes with evidence of CHIP (Ref. ^34^); (ii) genes with evidence of CES reported in Refs.^26,31,32,47^; (iii) genes nominally associated with CES at α = 0.05 (Ref. ^32^); and (iv) genes with posterior probability > 0.8 of a CES effect (Ref. ^26^). This left 17,691 (out of 17,962) genes without a flag.

To avoid inflation of gene-level statistics due to overlapping coding regions, we implemented a partial censoring procedure. For each pair of genes with overlapping coding sequences, we excluded the shorter gene. For larger sets of overlapping genes, we retained the subset with the maximal total coding length (Refs. ^20,31^).

For the functional analysis, we selected 4 molecular function GO terms: “channel activity” (GO:0016917), "transcription regulator activity" (GO:0140110), “ribonucleotide binding” (GO:0032553) and "histone modifying activity" (GO:0140993).

### Known gene-disease associations

We used gene-disease association data from four curated databases: ClinGen^41^, GenCC^42^, OMIM^24^ and Gene2Phenotype^43^. All databases were accessed on October 1, 2026. For OMIM, we required evidence of an autosomal dominant association with disease. For the other three databases, we required both an autosomal dominant mode of inheritance and evidence classified as “Strong” or “Definitive”. For NDD, we defined candidate genes as those lacking established autosomal dominant disease associations in all four databases.

For the remaining disease groups, we used phenotype-specific criteria to distinguish known associations from candidate findings. For ASD, we required candidates to lack autism-related annotations in OMIM and Gene2Phenotype, not be included in Simons Searchlight, and have a SFARI Gene score below 1. For CHD/CDH, candidates were required to lack CHD- or CDH-related annotations in OMIM.

For DEE, we required the absence of DEE-related annotations in OMIM and DEE-related entries in Genes4Epilepsy^51^. The OMIM phenotype lists used for each disease group are provided in Supplementary Table S21. Finally, we additionally annotated candidates using PanelApp^46^ and evidence from prior statistical association studies, without excluding genes based on these annotations. All resources were accessed on October 1, 2026.

### Statistics

This section summarizes the statistical procedures underlying ASCEND, cross-phenotype analyses, and the diagnostic framework (ASCEND-Diag). Detailed derivations are provided in Supplementary Texts S2 and S3.

#### ASCEND summary statistics

For a VCF-like file containing *de novo* variants from a trio cohort, ASCEND first annotates variants as synonymous, missense, or predicted loss-of-function (pLoF), as described above. It then computes the gene-level summary statistics: (i) counts of pLoF variants, including both SNVs and frameshift indels; (ii) for each missense functional impact score (AlphaMissense, REVEL, and PrimateAI-3D), sums of mutational targets, defined as the probabilities that a randomly occurring missense variant within the gene, sampled proportionally to Roulette mutation rates, attains a lower score than the observed variant; and (iii) positional mutational targets, defined as the probabilities that a randomly occurring missense variant falls upstream of each observed variant along the coding sequence. ASCEND additionally records per-gene synonymous variant counts for normalization of mutation rates as well as for summary statistics-level quality control. These summaries can be aggregated across cohorts without sharing individual variants (Supplementary Text S2).

#### Assessment of statistical significance

Following Ref.^20^, we precomputed gene-level mutational targets corresponding to the expected numbers of missense and pLoF SNVs under the Roulette mutation rate model. These expectations were normalized using genome-wide synonymous variant counts. For frameshift indels, we approximated per-gene mutational targets as proportional to the number of coding positions and normalized them using the genome-wide observed-to-expected ratio of pLoF SNVs, assuming that the same genome-wide scaling factor applies to both variant classes. The resulting pLoF SNV and frameshift indel counts and mutational expectations were combined to produce the expectation for the Poisson enrichment test.

Using the summary statistics, ASCEND computes several P-values for each gene: (i) a Poisson P-value for pLoF enrichment; (ii) three Irwin–Hall–Poisson (IHP) P-values, corresponding to AlphaMissense, REVEL, and PrimateAI-3D, based on sums of missense mutational targets; and (iii) a χ² or Gamma approximation to the P-value for missense clustering, conditional on the number of observed missense variants.

The three missense enrichment P-values are first combined using the Cauchy combination method, which accounts for the dependence between tests. The resulting three P-values (pLoF enrichment, combined missense enrichment and functionality, and missense clustering) are then combined using a modification of Fisher’s method that accounts for the discreteness of the component P-values. ASCEND also implements an optional weighted combination, although equal weights were used throughout this study (Supplementary Text S2).

Finally, we incorporated gene-level constraint against heterozygous loss-of-function variation, estimated using *s*_het_(NB) values derived from gnomAD v4, into a contamination-aware weighted false discovery rate (wFDR) procedure. Weights were normalized to have a mean of one and defined as proportional to the probability of an autosomal dominant disease association in OMIM within the corresponding *s*_het_(NB) percentile. Details of the weighting as well as contamination-aware Benjamini–Hochberg procedures are provided in Supplementary Text S2.

#### Statistical calibration and simulations

We evaluated the calibration of ASCEND using three complementary sources of null variation: unaffected control trios, variants simulated under the Roulette mutation rate model and randomly sampled rare variants (allele frequency < 0.01%) from gnomAD v4. Control cohorts were analyzed both individually and through meta-analysis of their summary statistics to assess calibration under cohort aggregation. We examined the distributions of individual and combined P-values against their theoretical null expectations. For results, see Extended Data Figures 2-4 as well as Supplementary Figures 1 and 2.

Additional simulations assessed the accuracy of the IHP and Gamma approximations, the effects of discreteness in the distribution of missense positions and functional scores, and the sensitivity of false discovery control to duplicated samples. We also evaluated the statistical power of individual ASCEND components under alternative configurations of disease-associated variation (Supplementary Text S2).

#### Comparison with the existing methods

We compared ASCEND with DeNovoWEST and TADA using the developmental disorder dataset of Kaplanis et al. (2020). Performance was assessed using seven reference sets of established disease-associated genes: the autosomal dominant genes present in OMIM, Gene2Phenotype, ClinGen and GenCC as well as in any two, three or in all four of these resources. We compared precision-recall curves, average precision, ROC-AUC and recall at rank 1000, numbers of significant gene discoveries under the recommended significance criteria for each method, and the enrichment of established disease genes among findings unique to each approach. Significance of differences in average precision was evaluated using paired bootstrap resampling (Supplementary Text S2, Supplementary Table S23).

#### Estimation of shared genetic component

Following Ref.^16^, we model the effect of disease ascertainment on *de novo* variant enrichment using a Poisson-Negative Binomial mixture. In this framework, variant counts in non-causal genes are assumed to follow a Poisson distribution with mean determined by the synonymous-scaled mutation rate. Counts in causal genes, which are enriched due to ascertainment, are modeled using a Negative Binomial distribution that captures both the inflation of the mean and the inflation of variance relative to the mean. To avoid modelling within-gene heterogeneity of effects, only pLoF variants are considered.

For a pair of conditions *A* and *B*, we assume that enrichment effects are independent conditional on gene status (two-dimensional causal/non-causal label). Under this model, nine parameters are required: (i–iii) the fractions of genes associated with *A*, *B*, and both *A* and *B*; and (iv–ix) parameters governing mean and variance inflation for enrichment in *A*, *B*, and their shared component.

To improve stability of inference, we assume that the distribution of enrichment effects (mean and variance inflation) is shared across conditions and estimate these parameters from the NDD dataset. This yields three parameters for NDD: the fraction of genes with enrichment and the corresponding mean and variance inflation. For each secondary condition, we then estimate the fraction of genes with enrichment using maximum likelihood, and, assuming a uniform prior on [0,1], infer the fraction of enriched genes in NDD among those enriched in the secondary condition.

Finally, we repeat the analysis using pLoF signals with and without filtering of CES and CHIP genes to assess the impact of mutation rate misspecification for these genes. Posterior means and 95% credible intervals are shown in Fig. 3a. Additional details are provided in Supplementary Text S3.

#### Cross-phenotype analysis via independent filtering

We denote the aggregated NDD dataset as the primary cohort and the other datasets analyzed in conjunction with NDD as secondary cohorts. Independent filtering exploits the fact that, given two statistics computed on the same set of genes and independent under the null (i.e., in the absence of enrichment), one statistic can be used to filter the set of genes prior to testing with the second statistic without inflating the false discovery rate^56^. This reduces the multiple testing burden and increases power when signals are positively correlated across cohorts.

For each secondary cohort (ASD, CHD/CDH, and DEE), we restricted the set of genes (N = 17,962) to those not affected by CES/CHIP filtering and significant in the primary (NDD) cohort under Bonferroni correction of raw (unweighted) P-values at a significance level of 0.05 (N = 309). We then applied FDR control to the genome-wide ASCEND P-values computed in the restricted set.

We did not use weighted FDR in this setting, as gene-level s_het_-based weights would introduce dependence between the filtering statistic (from the primary cohort) and the testing statistic (from the secondary cohort) under the null, violating the assumptions of independent filtering. To distinguish this procedure from genome-wide weighted FDR, we refer to it as independent filtering FDR (IFFDR).

#### ASCEND-Diag procedure

Consider a family of conditions D, a specific condition A such that A ⊂ D, and a variant v in a gene associated with A. ASCEND-Diag estimates the diagnostic causal probability (DCP), defined as the probability that an individual carrying v and affected by a condition within D is affected specifically by A. The procedure combines information from (i) d*e novo* enrichment in the gene associated with A, (ii) the gene-specific distribution of missense functional impact scores, (iii) genome-wide distributions of missense effects, and (iv) the probability of incorrect variant annotation for pLoF variants.

We first obtain an enrichment-based likelihood of DCP by modeling the observed *de novo* variants in each gene and annotation class as a mixture of causal and non-causal variants, with counts modeled using Poisson distribution. For pLoF variants, we jointly consider pLoF SNVs and frameshift indels, combining their observed counts and mutational expectations as described above. We additionally account for the probability of pLoF misannotation, assumed to be 30% based on previous studies^67^. The inference depends on the prevalence of the broader class of conditions D, assumed to be 1% for NDD, 1.5% for ASD, 1% for CHD, and 0.1% for DEE. Because this procedure assumes that the relative prevalence of conditions comprising D is comparable between the analyzed cohort and the general population, we excluded NDD cohorts with substantial diagnostic ascertainment biases (UDN, GREGoR and 100KGP) from DCP estimation.

For missense variants, we additionally incorporate information from functional impact scores (AlphaMissense, REVEL and PrimateAI-3D). To account for differences in score distributions and mutation rates across genes, we transform raw scores into within-gene mutation-rate-weighted quantiles, which are uniformly distributed under the null mutation model. We model the distribution of these quantiles among pathogenic variants using a two-component Beta mixture fitted to variants classified as “Pathogenic” in ClinVar (accessed November 1, 2026). Of 115,007 variants with this classification, 2,561 overlapping with variants in the analyzed cohorts were excluded before fitting to avoid potential circularity.

For each gene and functional score, the observed missense variants are modeled as a mixture of the uniform background distribution and the estimated pathogenic score distribution. We combine the corresponding score likelihood with the enrichment-based likelihood to infer the gene-specific contribution of causal variants and estimate the DCP of individual variants based on their functional scores. To account for heterogeneity in missense effects and score accuracy across genes, we additionally estimate a genome-wide distribution of gene-level effects by fitting a Beta distribution across established disease-associated genes.

We obtain posterior estimates using a uniform prior on [0,1] and the enrichment-based likelihood for pLoF variants, or the combined enrichment and functional-score likelihoods for missense variants. Point estimates are derived from the resulting posterior distributions. Detailed derivations and implementation are provided in Supplementary Text S3.

To assess the accuracy of DCP predictions, we leveraged detailed phenotypic descriptions and clinical diagnoses available for participants in UDN and PCGC. For variants observed in genome-wide significant NDD and CHD genes, we manually reassessed clinical diagnoses and calculated DCP estimates. Predictive performance was evaluated using (i) receiver operating characteristic (ROC) curves with clinical diagnoses as the reference, (ii) Mann–Whitney U tests comparing DCP estimates between diagnostic matches and mismatches, and (iii) concordance between predicted DCP values and observed frequencies of diagnostic matches.

### Validation

We considered four categories of evidence for gene-phenotype associations. First, we assessed clinical evidence, requiring multiple patients with variants of the same annotation class in the same gene to show similar phenotypes. Specifically, we considered: (i) clinical similarity among variant carriers in cohorts with accessible phenotype data (UDN, RUMC, DDD through DECIPHER, and PCGC); (ii) multiple case reports with concordant phenotypes or published case series; (iii) phenotypes reported through GeneMatcher^44^; and (iv) additional clinical cases identified through GeneMatcher and conference abstracts. For individuals in UDN and PCGC, we additionally reviewed available molecular diagnoses, including previously identified causal variants, to assess candidate variants in the context of existing genetic diagnoses. We further confirmed the absence of conflicting molecular diagnoses.

Second, we assessed vertebrate model organism evidence. To reduce ambiguity in phenotype interpretation, we focused on phenotypes of full or partial gene knockouts in vertebrate models, predominantly mice, rats and zebrafish. Using phenotypes reported by the IMPC web server^68^ and individual studies, we evaluated concordance between human phenotype groups and model organism phenotypes.

Third, we assessed other biological evidence, including phenotypes in non-vertebrate model organisms, cell-based experiments, membership in pathways associated with the disease, protein-protein interactions with disease-causing genes, GWAS associations, and known biological functions.

Fourth, we applied negative filters for potential technical artefacts at both gene and variant levels. In addition to the CES/CHIP filters described above, we considered overlaps identified by our coding-sequence overlap procedure. If a candidate gene overlapped a known disease-causing gene or was part of a multi-gene transcript involving a known disease-causing gene, we classified it as a known disease gene rather than a novel candidate if the observed *de novo* variants occurred in the known pathogenic sequence.

Independently of expert validation, we performed LLM-based literature curation using an agentic pipeline building on two previously published LLM methods, PEPPER-LLM^25^ and PESTO^45^. The pipeline used Claude Sonnet 5.5 (Anthropic) for all agents and Claude Haiku 5.5 to triage retrieved articles by relevance. It analyzed PubMed abstracts, full texts from Europe PMC when available, and 43,420 abstracts accepted to the American Society of Human Genetics (ASHG) annual meetings between 2009 and 2023 (2020 and 2021 not included). ASHG abstracts are copyrighted by their authors and cannot be redistributed; the index of the abstracts used (year, page, title, authors) is available on Zenodo (https://doi.org/10.5281/zenodo.24671071), and abstract texts are available from the ASHG abstract archive.

The pipeline consisted of four agents: (i) a clinical evidence agent that collected and assessed published clinical evidence; (ii) a model organism evidence agent that evaluated vertebrate knockout phenotypes; (iii) a molecular biology evidence agent that gathered functional and mechanistic evidence; and (iv) a summary agent that integrated the results. The pipeline did not deduplicate patients across reports, so patient counts are upper bounds. To help identify overlapping reports, the clinical evidence agent recorded for each report the variants, clinical center and country, and cohort membership (UDN, GREGoR, DDD, RUMC, GEL).

Unlike PEPPER-LLM^25^, which identifies disease associations for a given gene without specifying a disease of interest, our pipeline follows PESTO in searching for evidence linking a gene to a predefined condition (NDD, ASD, CHD/CDH or DEE). It builds on PESTO’s relevance triage and optional full-text review but extends its approach in four ways: (1) it uses dedicated agents to assess clinical, vertebrate model organism and molecular biology evidence, rather than grouping non-human evidence into a single “Hypothesized” category; (2) it records the reported variants and phenotypes, clinical centers and cohorts; (3) it generates a detailed report for each gene, with a strength rating for each line of evidence; and (4) it extends the literature search beyond PubMed to include ASHG conference abstracts.

The resulting automated assessments are summarized in Supplementary Tables S12–S15, with full per-gene results available on GitHub (https://github.com/jeremyguez/ndd_agent). The expert curators also considered evidence identified by the agentic pipeline, but the LLM-generated assessments were not used to assign evidence tiers.

Candidate genes were assigned to four evidence tiers based exclusively on independent expert assessment. Tier 1 included genes with clinical evidence. Tier 2 included genes with insufficient or no clinical evidence but supporting vertebrate model organism evidence. Tier 3 included genes with insufficient or no clinical and vertebrate model organism evidence but other supporting biological evidence. Tier 4 included genes for which no supporting evidence was identified. Genes flagged by the negative filters were discarded regardless of supporting evidence. Detailed expert assessments and tier classifications for individual genes are provided in Supplementary Text S1, whereas the independent LLM-based results are presented in Supplementary Tables S12–S15 and the associated GitHub repository.

### *Champ1* mouse model

All experiments using mouse models were conducted in accordance with the recommendations in the Guide for the Care and Use of Laboratory Animals of the National Institutes of Health. The associated protocols were approved by the Institutional Animal Care and Use Committee of Baylor College of Medicine (Animal Welfare Assurance #A3832-01).

Mice carrying the *Champ1^em1(IMPC)Mbp^* allele (C57BL/6NCrl-*Champ1^em1^ ^(IMPC)Mbp^*^/Mmucd^; MMRRC stock 065591-UCD; RRID) were obtained from the Mutant Mouse Resource and Research Center and maintained on a C57BL/6NCrl background. Embryos were collected at E16.5 and fixed in buffered Formalde-resh solution (Fisher) or 4% buffered paraformaldehyde (PFA). After fixation, the specimens were washed in phosphate-buffered saline (PBS), dehydrated in ethanol, embedded in paraffin and sectioned at 10μm. Sections were then stained with hematoxylin and eosin for microscopic analysis.

Histological assessment of the heart was used to assess for ventricular septal defects. Genotyping was determined using polymerase chain reaction. Histological sections from 12 *Champ1+/+* and 16 *Champ1−/−* embryos were evaluated for perimembranous ventricular septal defects, muscular ventricular septal defects, double-outlet right ventricle/overriding aorta, and right-sided aortic arch (see Supplementary Table S20).

### Zebrafish husbandry and CRISPR editing

Evidence tiers were assigned before incorporating the results of the mouse and zebrafish experiments performed in this study. Zebrafish (*Danio rerio*) were raised and maintained as follows. Adult zebrafish were raised in 15L tanks containing a maximum of 24 individuals, and under a 14h to 10h light-dark cycle. The water had a temperature of 28.5 °C and a conductivity of 200 µS and was continuously renewed. The fish were fed three times a day, with dry food and *Artemia salina* larvae. Embryos were raised in E3 medium, at 28.5 °C, under constant darkness. 50% AB/50% TL mixed strain obtained from the European Zebrafish Resource Center (EZRC) was used as wild-type (WT) for this study.

We used the ChopChop online tool (https://chopchop.cbu.uib.no/) to design CRISPR (clustered regularly interspaced short palindromic repeats) guide RNAs (gRNA) against the following genes in zebrafish: *maea* (gRNA: 5’-GTGGAGCACTTACTACGCTGCGG-3’), *arid4a* (gRNA: 5’-GGAATACTCAGGTTTGGACAGGG-3’) and *ppp6r3* (gRNA: 5’-TGCCGATCAGGACGATGTCGGGG-3’).

Fertilized WT eggs were injected at one-cell stage with a cocktail of 150 pg guide RNA and 200 pg Cas9 protein. CRISPR efficiency was assessed by amplifying the target region by primers flanking the gRNA binding site from total DNA of 2 days post-fertilization (dpf) F0 injected zebrafish embryos. PCR products were denaturated and re-annealed as follows: 95°C for 2 min, cooling progressively to 85°C (−2°C per second) and then 25°C (−0.1°C per second to 25°C) and finally 16°C. The PCR products were run on 15 % acrylamide PAGE gels to visualize homo- and heteroduplexes, indicative of small indels. We validated the presence of genetic editing for *ppp6r3*, *maea* and *arid4a* in >70% of injected embryos (founders, F0).

F0 CRISPR zebrafish larvae were fixed at 5 dpf and the distance between the eyes was measured as a proxy for head size. All the experiments were repeated at least twice and a Mann-Whitney test was carried out between pairs of conditions to assess the statistical significance of the observed phenotype.

## Supplementary Information

### Supplementary Texts

**Supplementary Text S1** provides manual clinical and biological review of candidate gene findings, including published human evidence, model-organism data, pathway or functional support, and tiered interpretation of gene validity.

**Supplementary Text S2** describes the gene-discovery framework (ASCEND algorithm) used to test for enrichment of *de novo* variation across cohorts, along with the statistical derivations, power calculations, and some additional considerations.

**Supplementary Text S3** describes the diagnostic statistical framework (ASCEND-Diag algorithm) for interpreting individual *de novo* variants, including the estimation and calibration of variant-level probabilities of causality (DCP).

### Supplementary Tables

S1 Analyzed trio cohorts, cohort sizes and counts of observed de novo variants.

S2 List of genes eligible for inclusion in ASCEND analyses.

S3 Genes excluded from association testing due to evidence of clonal expansion in spermatogonia (CES) or clonal hematopoiesis (CHIP).

S4 Gene-level s_het estimates, weighted FDR weights, unweighted P-values, weighted P-values (Q-values), and FDR-adjusted values across analyzed cohorts.

S5 Complete ASCEND results and gene-level summary statistics for neurodevelopmental disorders (NDD).

S6 Complete ASCEND results and gene-level summary statistics for the exome-wide autism spectrum disorder (ASD) analysis.

S7 Complete ASCEND results and gene-level summary statistics for ASD, restricted to NDD-associated genes.

S8 Complete ASCEND results and gene-level summary statistics for the exome-wide congenital heart defects and congenital diaphragmatic hernia (CHD/CDH) analysis.

S9 Complete ASCEND results and gene-level summary statistics for CHD/CDH, restricted to NDD-associated genes.

S10 Complete ASCEND results and gene-level summary statistics for the exome-wide developmental and epileptic encephalopathy (DEE) analysis.

S11 Complete ASCEND results and gene-level summary statistics for DEE, restricted to NDD-associated genes.

S12 Summary of LLM-assisted evidence curation for NDD candidate genes.

S13 Summary of LLM-assisted evidence curation for ASD candidate genes.

S14 Summary of LLM-assisted evidence curation for CHD/CDH candidate genes.

S15 Summary of LLM-assisted evidence curation for DEE candidate genes.

S16 Complete ASCEND results and gene-level summary statistics for unaffected control trios from Zhou et al.

S17 Complete ASCEND results and gene-level summary statistics for the GoNL control dataset.

S18 Complete ASCEND results and gene-level summary statistics for the gnomAD trio de novo dataset.

S19 Complete ASCEND results and gene-level summary statistics for the combined control dataset.

S20 Embryo-level phenotypic characterization of Champ1 knockout mice.

S21 OMIM phenotype annotations used to define sets of previously established phenotype-associated genes.

S22 Genes excluded from calibration analyses based on random sampling of rare variants from gnomAD v4.

S23 Results of synonymous variant-based quality control analyses for detecting sample duplication.

S24 Overlap between phenotype-specific gene sets derived from OMIM annotations, including counts of shared and phenotype-specific genes.

S25 Benchmarking of ASCEND against TADA and DeNovoWEST across seven reference gene sets, including performance metrics, bootstrap confidence intervals and paired performance differences.

S26 Guide RNAs and PCR primers used for CRISPR-mediated gene disruption in zebrafish.

S27 Individual head size measurements in control and CRISPR-edited zebrafish larvae

### Supplementary Datasets

Full per-gene LLM curation reports (https://github.com/jeremyguez/ndd_agent) ASHG abstract index (https://doi.org/10.5281/zenodo.24671071)

---

**Extended Data Figure 1.**
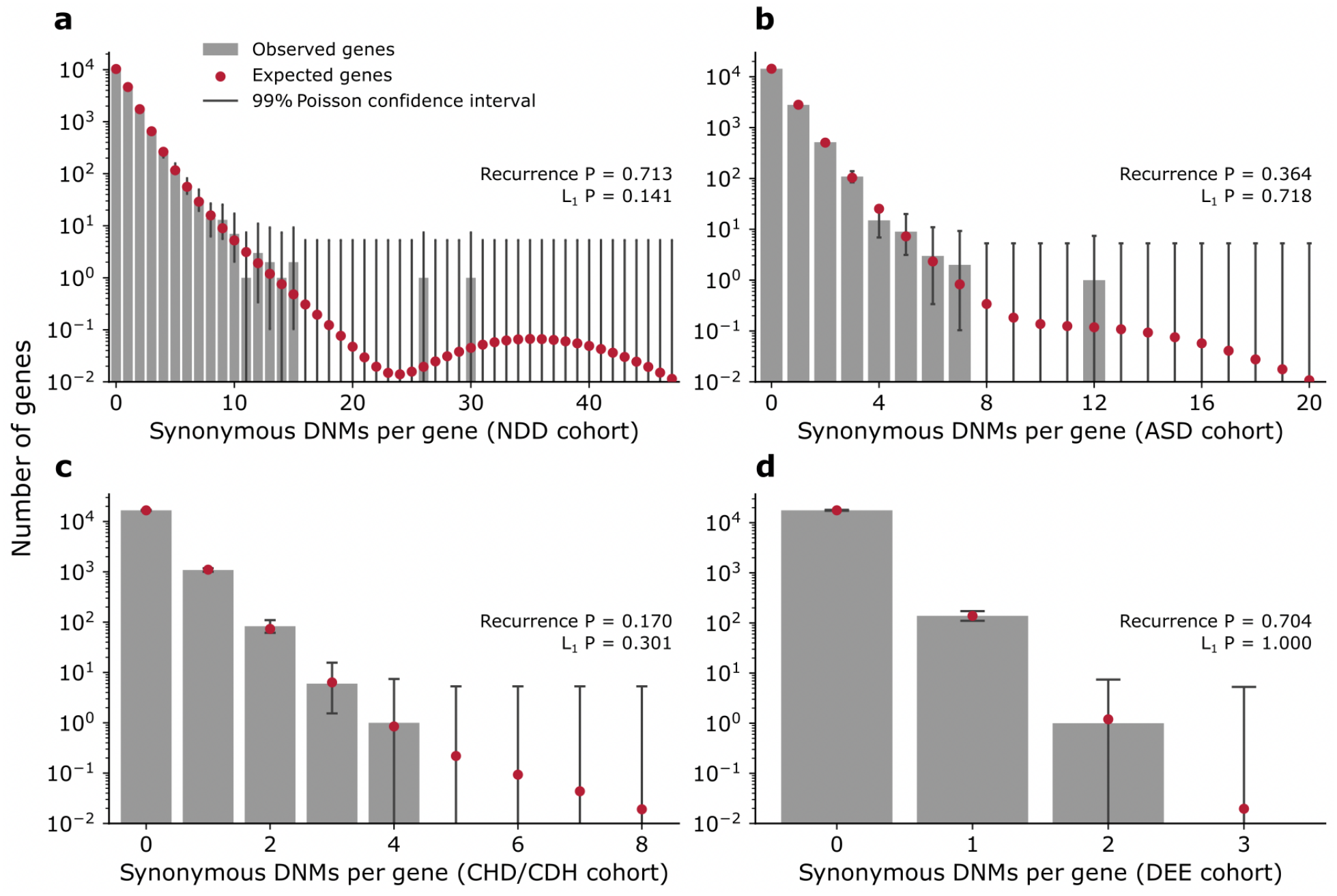
Calibration of synonymous *de novo* mutation counts across cohorts. Observed (gray bars) and expected (red points) distributions of synonymous *de novo* mutation counts per gene in cohorts ascertained for **(a)** neurodevelopmental disorders (NDD), **(b)** autism spectrum disorder (ASD), **(c)** congenital heart diseases and congenital diaphragmatic hernia (CHD/CDH), and **(d)** developmental encephalopathic epilepsy (DEE) cohorts. Expected counts were calculated under the null mutation model. Error bars indicate 99% Poisson confidence intervals for the observed number of genes in each bin. The y-axis is shown on a logarithmic scale. P-values indicate tests for enrichment of genes with recurrent synonymous mutations (Recurrence P) and deviations between observed and expected count distributions based on the L_1_ distance (L_1_ P).

**Extended Data Figure 2.**
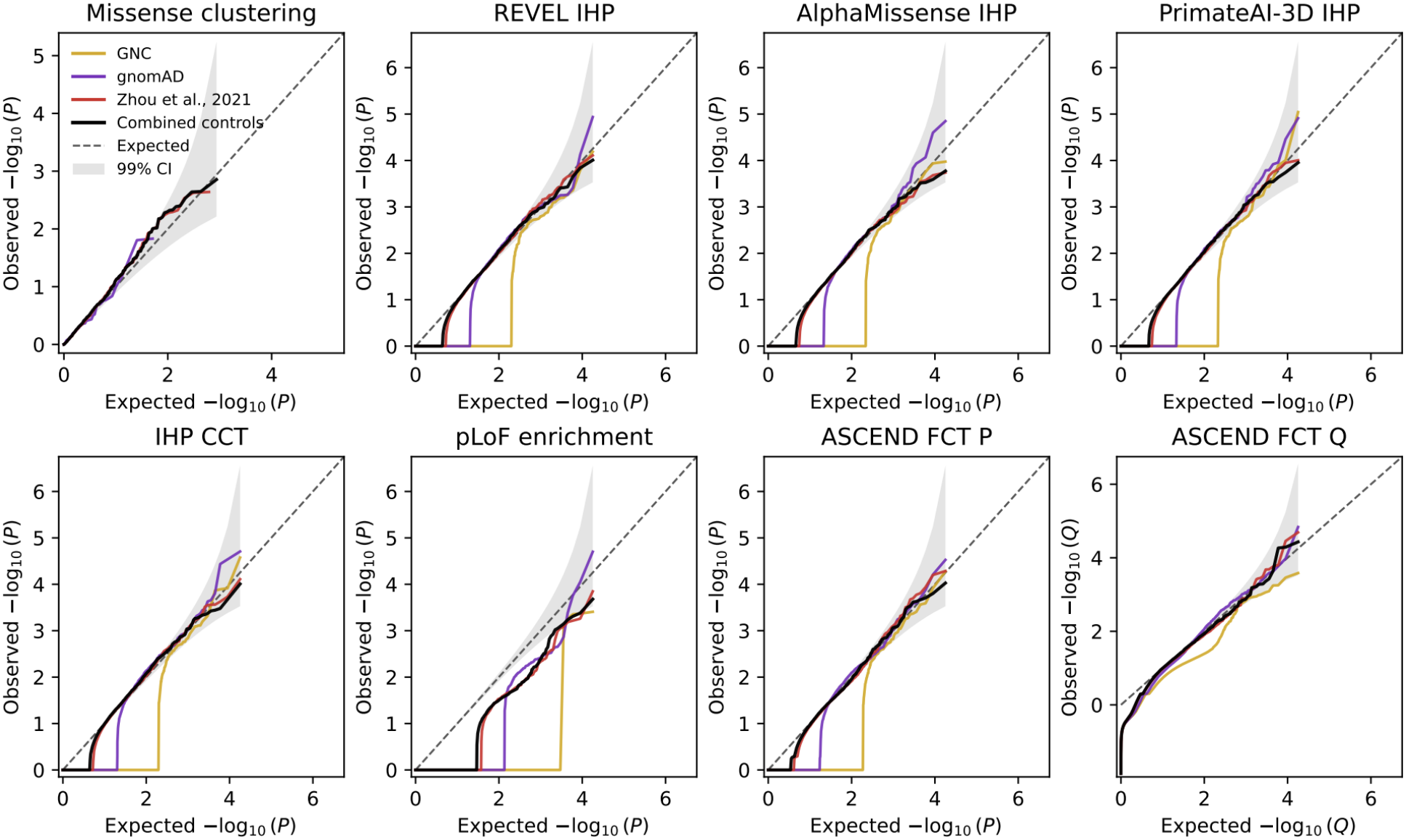
Calibration of ASCEND components in control cohorts. Quantile-quantile plots comparing observed and expected (0-1 uniform) distributions of P-values for the individual ASCEND components and combined statistics: missense clustering, Irwin-Hall-Poisson (IHP) missense enrichment tests based on REVEL, AlphaMissense and PrimateAI-3D scores, Cauchy combination of IHP P-values (IHP CCT), pLoF enrichment, the P-values combined with discrete-case Fisher combination (FCT) and Q-values used in the selection-aware weighted FDR procedure. Results are shown for three independent control cohorts (Genome of the Netherlands, gnomAD trios and Zhou et al., 2022) and their summary-statistics meta-analysis (combined controls, black lines). Known genes associated with clonal expansion in spermatogonia were excluded. The dashed diagonal line indicates the null expectation, and gray shading represents the Beta 99% confidence interval under the uniform null distribution, calculated using the number of genes in the combined control analysis.

**Extended Data Figure 3.**
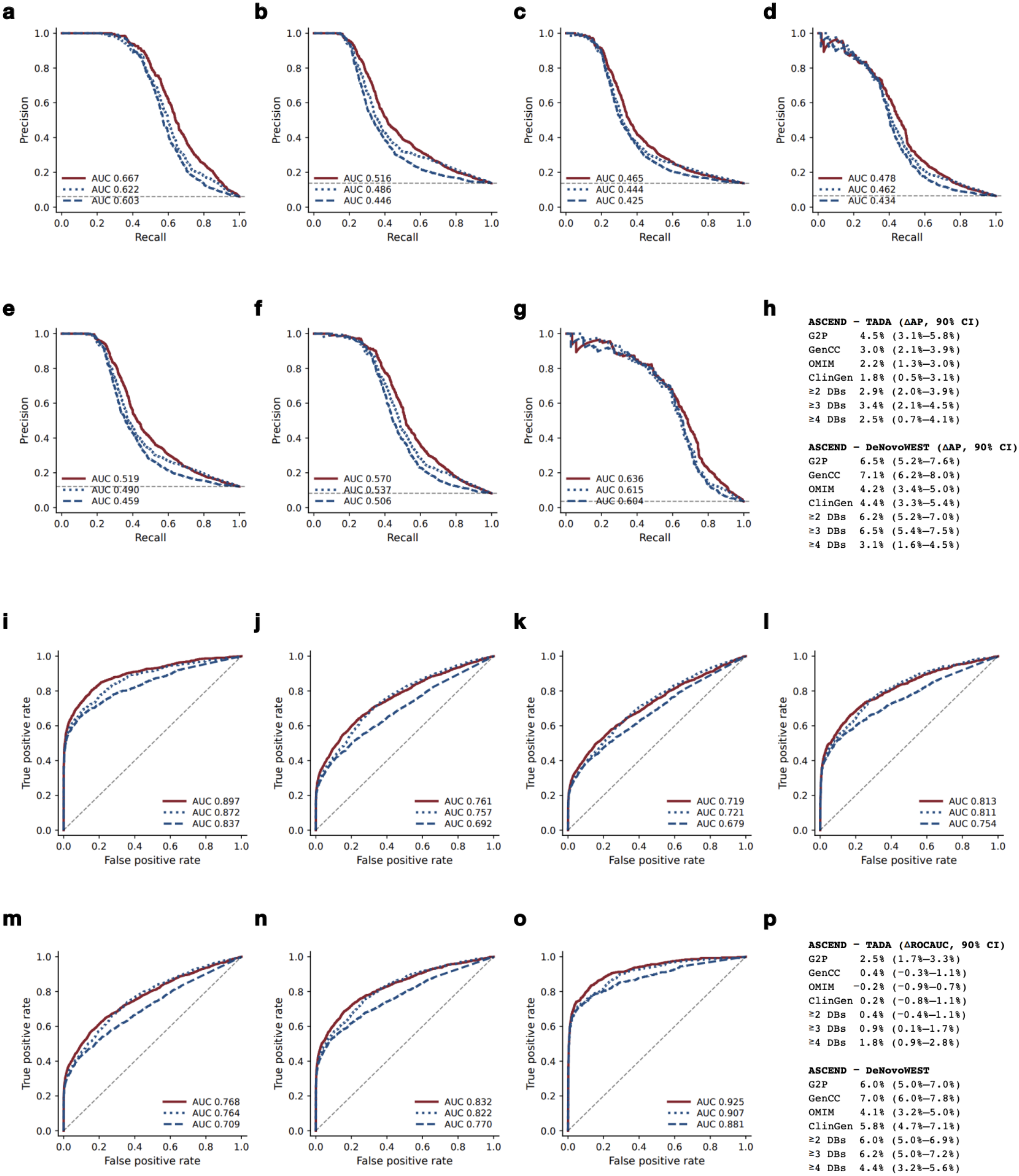
Performance of ASCEND, TADA and DeNovoWEST on the reference NDD dataset. Precision–recall (**a–g**) and receiver operating characteristic (ROC; **i–o**) curves comparing the performance of ASCEND, TADA and DeNovoWEST on the developmental disorder dataset of Kaplanis et al. (2020). Performance was evaluated against seven reference sets of established disease genes: Gene2Phenotype (G2P; **a, i**), GenCC (**b, j**), OMIM (**c, k**), ClinGen (**d, l**), and genes represented in at least two (**e, m**), three (**f, n**), or four (**g, o**) of these databases. ASCEND is shown in dark red (solid lines), TADA in blue (dotted lines), and DeNovoWEST in blue (dashed lines). AUC values indicate average precision (AP) for precision–recall curves and area under the ROC curve (ROC-AUC) for ROC curves. (**h, p**) Pairwise differences between ASCEND and the comparator methods in (**h**) AP and (**p**) ROC-AUC across the seven reference gene sets. Differences are reported in percentage points with 90% paired bootstrap confidence intervals based on 1,000 replicates. Positive differences indicate higher ASCEND AUCs.

**Extended Data Figure 4.**
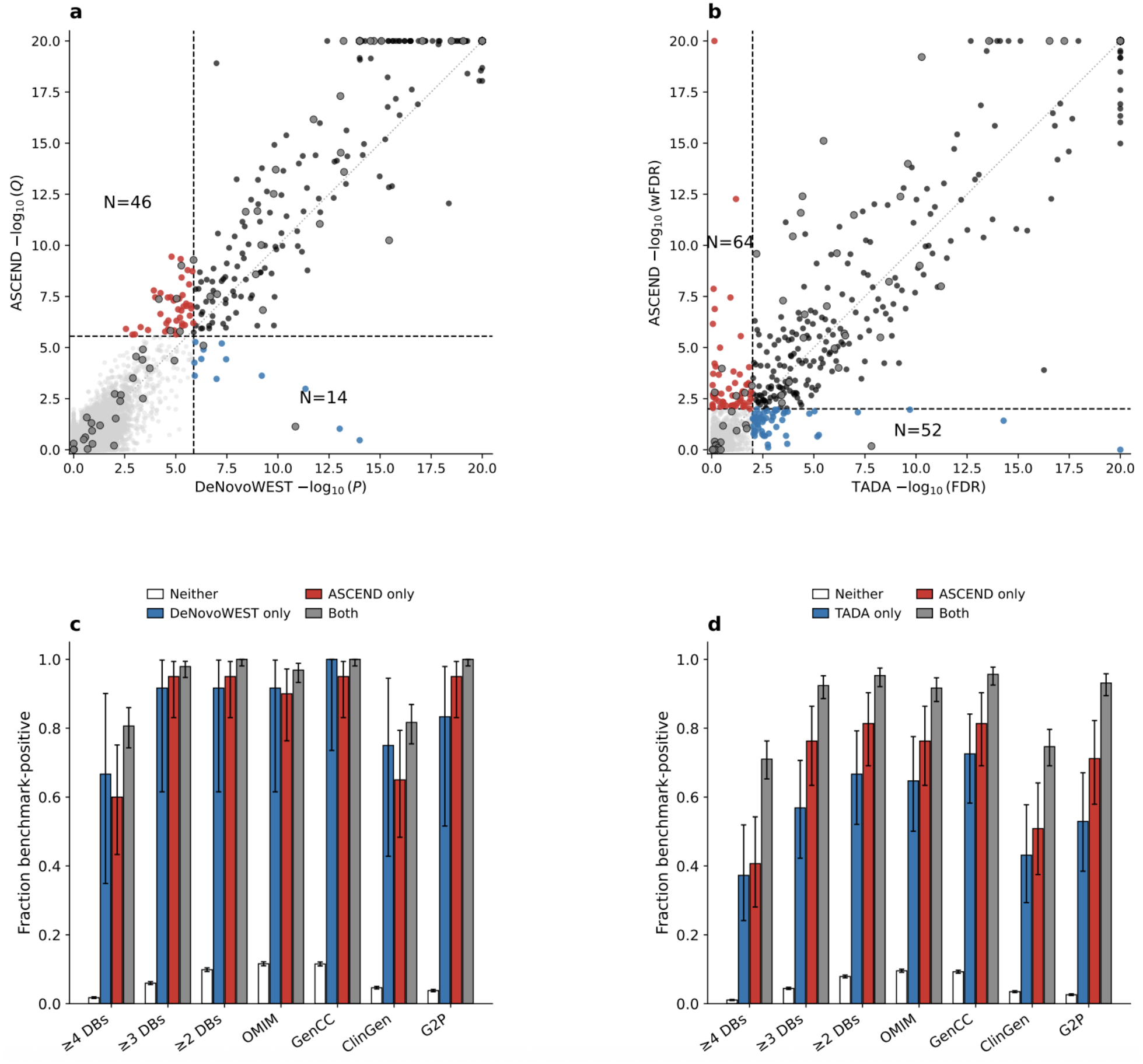
Concordance of results of ASCEND and DeNovoWEST/TADA. (**a,b**) Comparison of gene-level P-values as well as FDR levels between ASCEND and (**a**) DeNovoWEST or (**b**) TADA using the developmental disorder dataset of Kaplanis et al. Genes flagged for clonal expansions in spermatogonia (CES) or clonal hematopoiesis (CHIP) are indicated by gray points. Dashed horizontal and vertical lines indicate the significance thresholds: Bonferroni-corrected P (**a**) and FDR = 1% in (**b**). Diagonal dotted lines indicate equal statistical significance between methods. (**c,d**) Fractions of genes supported by established disease-gene annotations among genes identified exclusively by ASCEND and (**c**) DeNovoWEST or (**d**) TADA. Benchmark gene sets include genes represented in at least two, three, or four clinical databases, as well as genes individually represented in OMIM, GenCC, ClinGen, and Gene2Phenotype (G2P). Error bars indicate Beta confidence intervals for the estimated fractions.

**Extended Data Figure 5.**
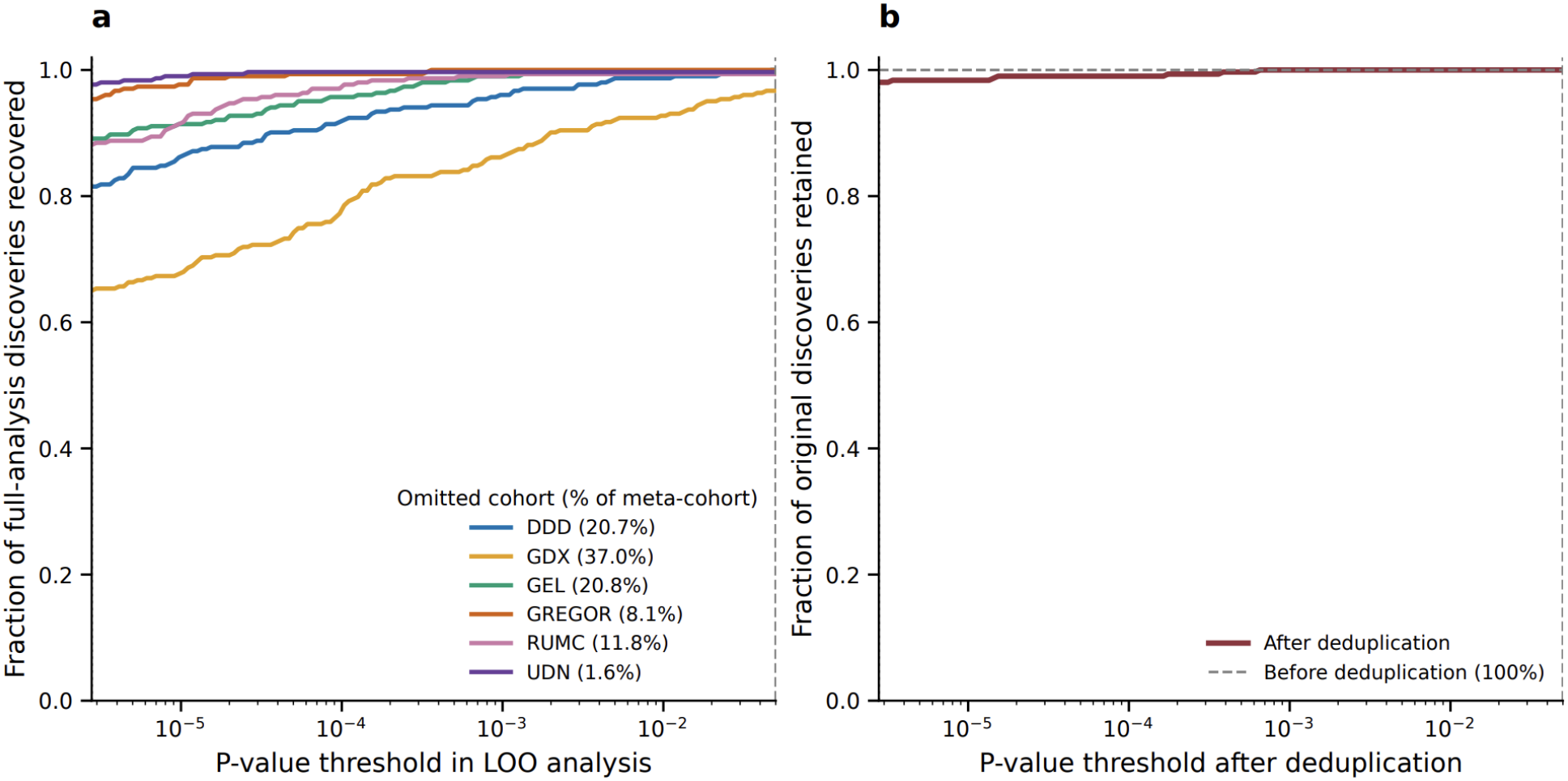
Robustness of NDD gene discovery to cohort removal and cross-cohort variant deduplication. (**a**) Leave-one-cohort-out analysis showing the fraction of genome-wide significant NDD genes from the full meta-analysis recovered at varying P-value thresholds after excluding each contributing cohort. Percentages in the legend indicate the proportion of synonymous *de novo* variants contributed by the omitted cohort. (**b**) Stability of NDD gene discoveries following conservative cross-cohort variant deduplication. The curve shows the fraction of genes reaching genome-wide significance before deduplication that remain significant at varying P-value thresholds after deduplication. In both panels, the x-axis represents the P-value threshold on a logarithmic scale. Vertical dotted and dashed lines indicate the Bonferroni-corrected genome-wide significance threshold (P = 0.05/17,962) and nominal significance threshold (P = 0.05), respectively.

**Extended Data Figure 6.**
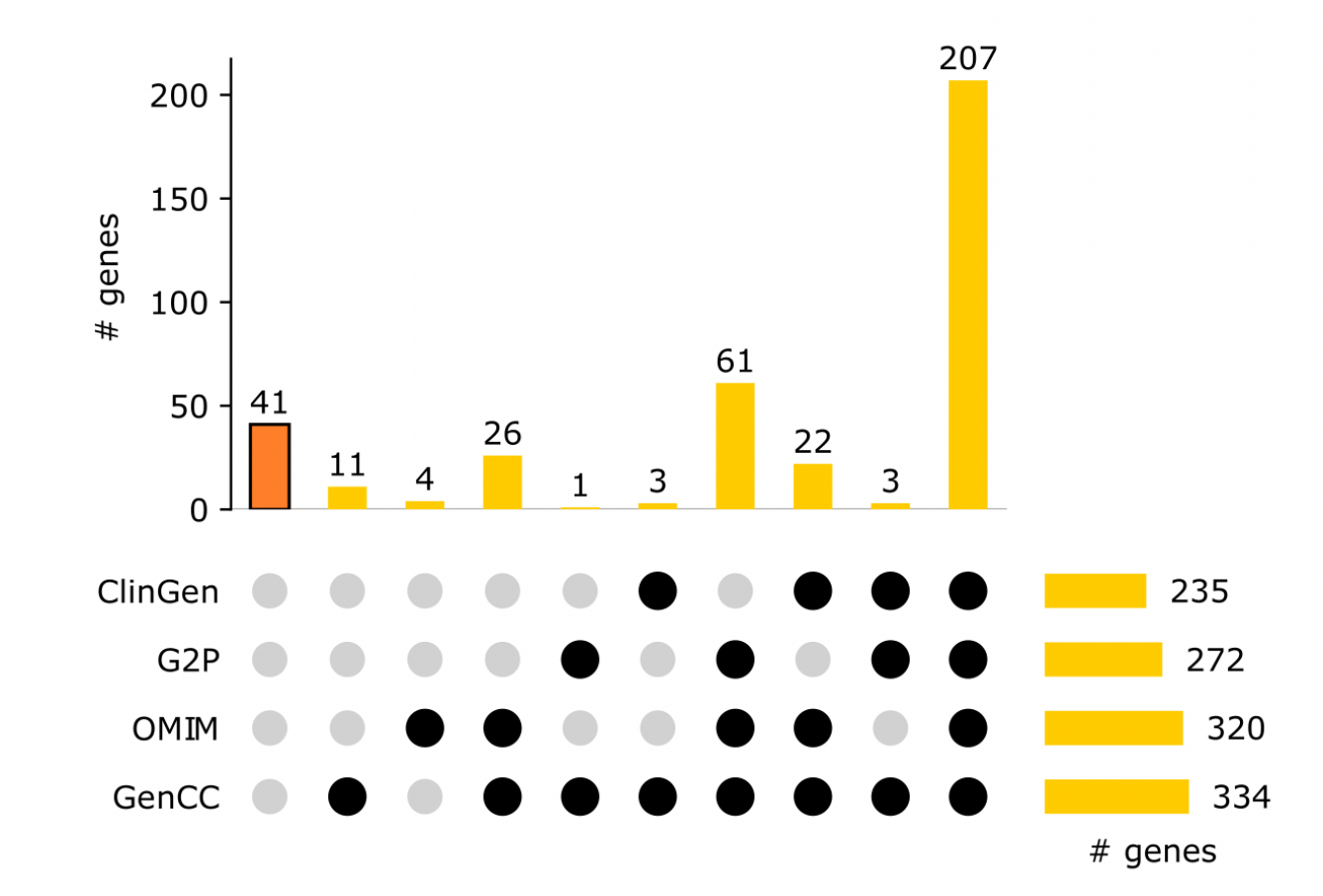
Overlap of non-CES NDD genes across curated clinical databases. UpSet plot showing the presence of non-CES genes significant at 1% FDR in the NDD analysis across the four curated clinical databases: OMIM, Gene2Phenotype, ClinGen, and GenCC. Intersections corresponding to genes designated as candidate novel findings are highlighted in yellow.

**Extended Data Figure 7.**
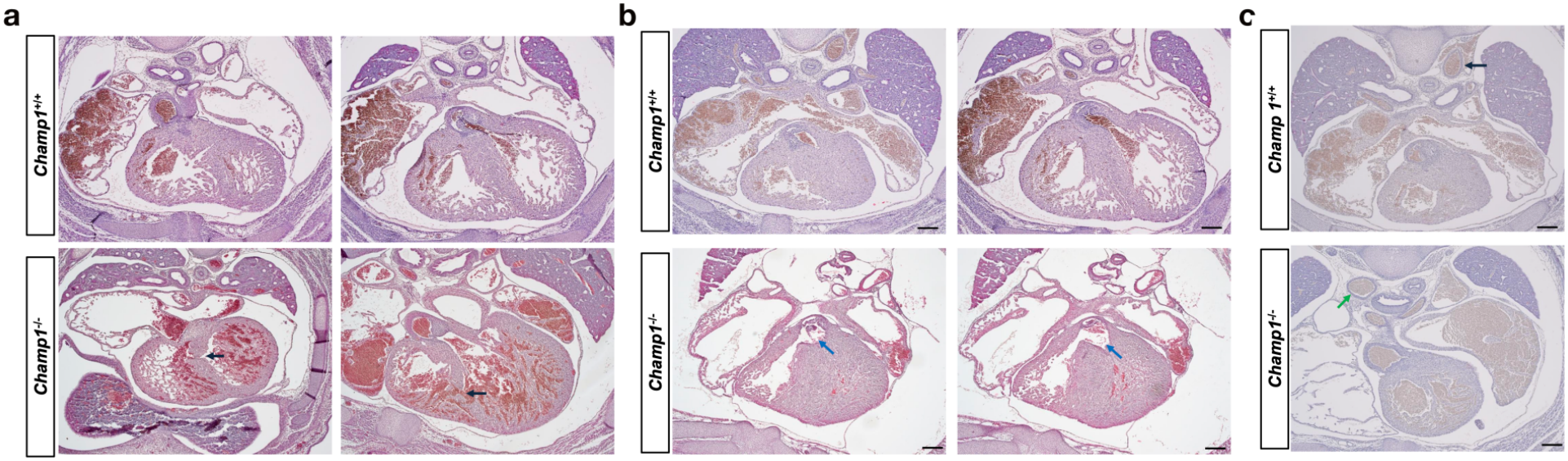
Cardiac histology from *Champ1* mouse knockouts. **(a-c)** Hematoxylin & eosin cardiac histology from E16.5 *Champ1^−^*^/−^ embryos (bottom) and *Champ1*^+/+^ littermate controls (top). Arrows point structural defects: (a) muscular ventricular septal defect, (b) double outlet right ventricle / VSD and right side aorta (c). Scale bars, 200 μm.

**Extended Data Figure 8.**
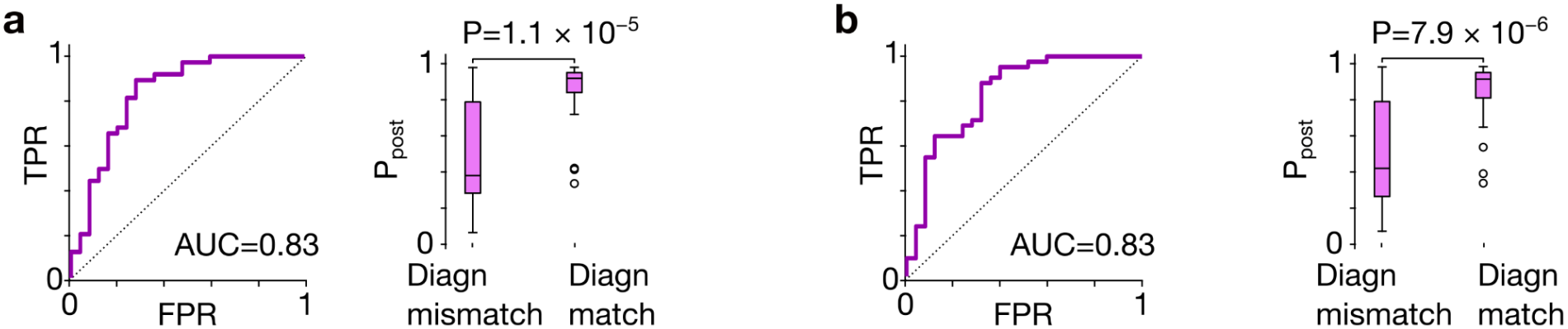
Performance of DCP estimates in the UDN cohort. Evaluation of DCP estimates using LOFTEE pLoF annotations together with AlphaMissense scores (**a**) or PrimateAI-3D scores (**b**) for missense variants. Left, receiver operating characteristic (ROC) curves for classification of diagnostic matches and mismatches. Right, comparison of posterior DCP estimates between diagnostic matches and mismatches.

**Extended Data Figure 9.**
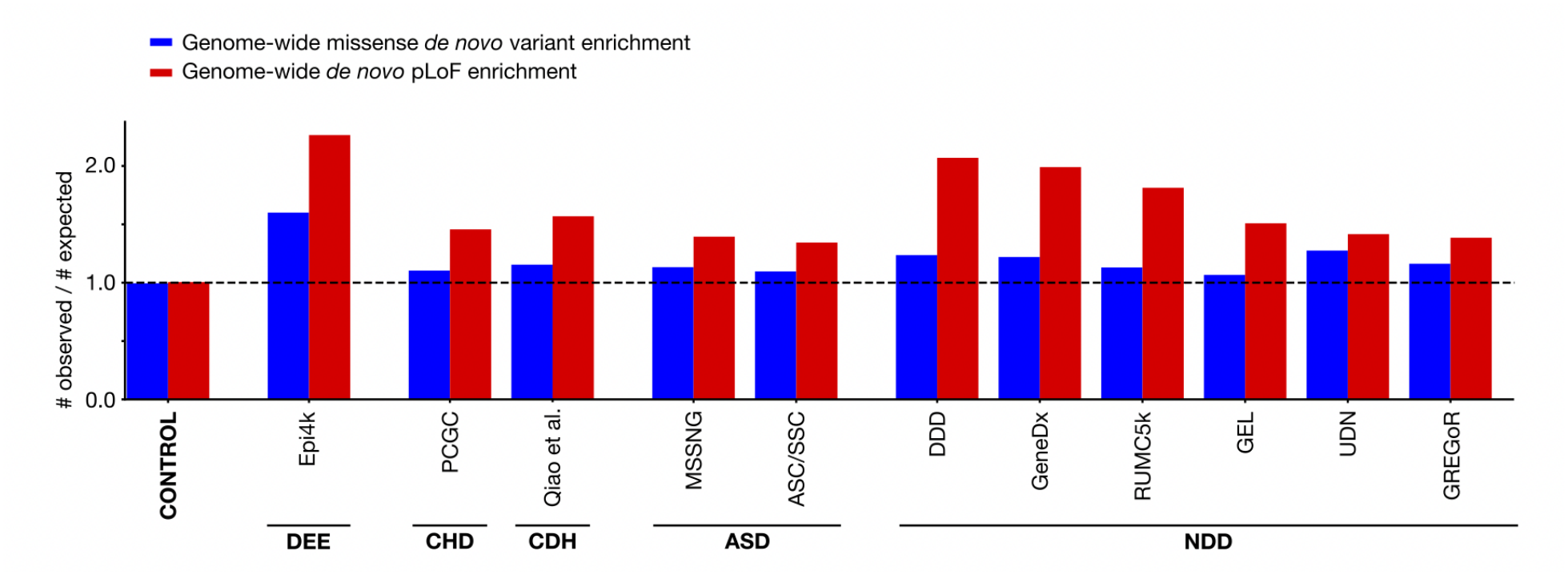
pLoF and missense enrichment across the studied cohorts. The ratios of observed-to-expected *de novo* counts are shown

**Extended Data Figure 10.**
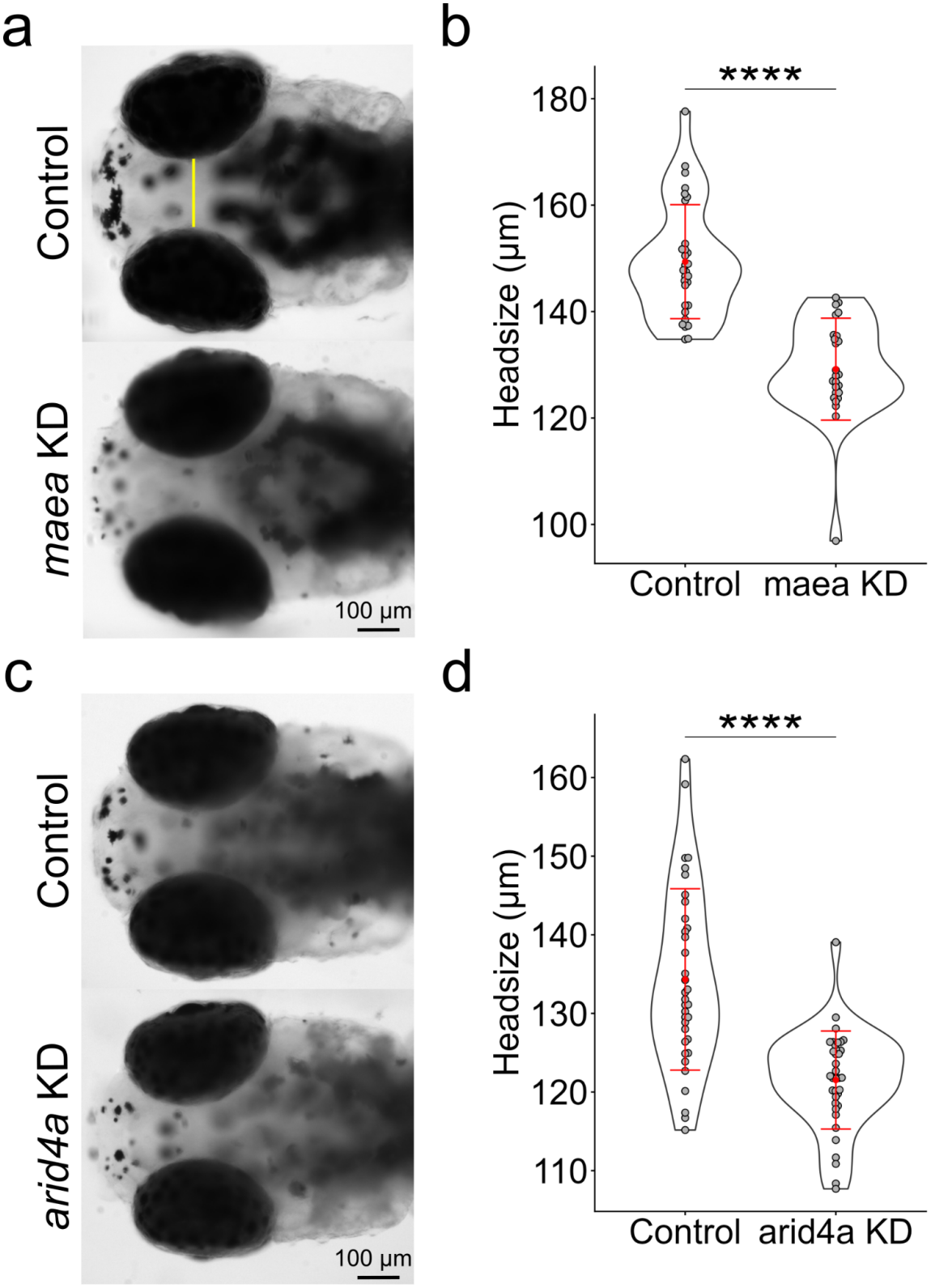
CRISPR-induced knock-out of *maea* and *arid4a* in zebrafish leads to microcephaly. **(a)** Dorsal views of the head of control larvae and larvae injected with *maea* guide RNA with CRISPR-Cas9 at 5 days post-fertilization (dpf). Yellow line indicates distance between the eyes. (b) Violin plot showing the distance between the eyes (proxy for head size) of control larvae and larvae injected with *maea* guide RNA with CRISPR-Cas9 at 5 dpf. A Mann-Whitney test was carried out between the two conditions (p=2.8×10^-10^). Scale bar, 100 μm. (c) Dorsal views of the head of control larvae and larvae injected with *arid4a* guide RNA with CRISPR-Cas9 at 5 dpf. (d) Violin plot showing the distance between the eyes (proxy for head size) of control larvae and larvae injected with *arid4a* guide RNA with CRISPR-Cas9 at 5 dpf. A Mann-Whitney test was carried out between the two conditions (p=4.1×10^-7^). Scale bar, 100 μm.

**Supplementary Figure S1.**
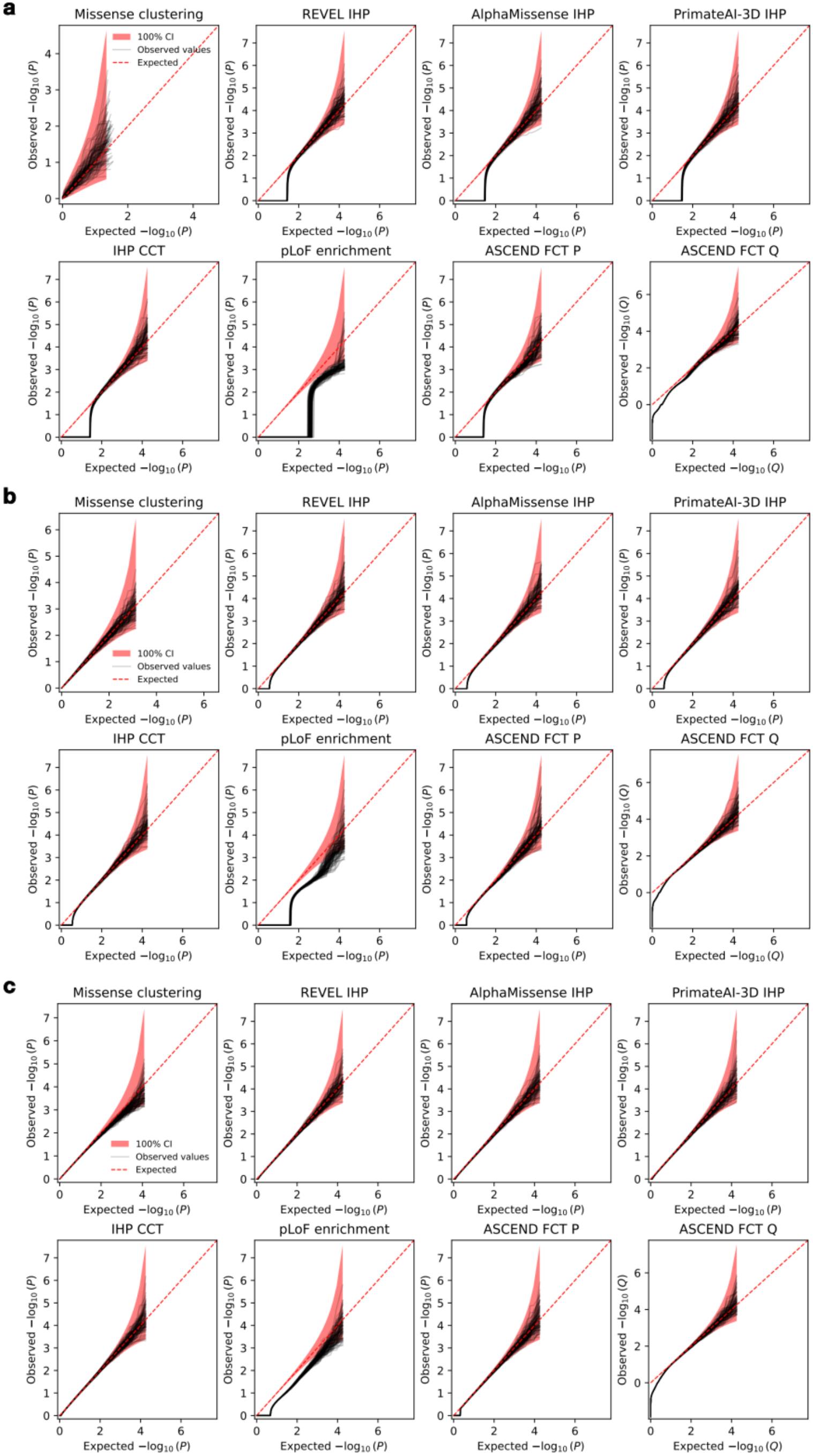
Calibration of ASCEND statistics on simulated *de novo* variants. Quantile-Quantile plots of the individual ASCEND components and combined statistics obtained from 100 pseudo-datasets generated by randomly sampling (**a**) 1,000, (**b**) 10,000, and (**c**) 100,000 coding SNVs from the Roulette mutation rate model. Each panel shows the distributions of P-values for missense clustering, Irwin-Hall-Poisson (IHP) enrichment tests based on REVEL, AlphaMissense and PrimateAI-3D scores, Cauchy combination of IHP P-values (IHP CCT), pLoF enrichment, and combined ASCEND FCT P-values and Q-values. Black lines represent individual pseudo-datasets, dashed red lines indicate the uniform null expectation, and red shading indicates pointwise 99.9% confidence intervals under the uniform null.

**Supplementary Figure S2.**
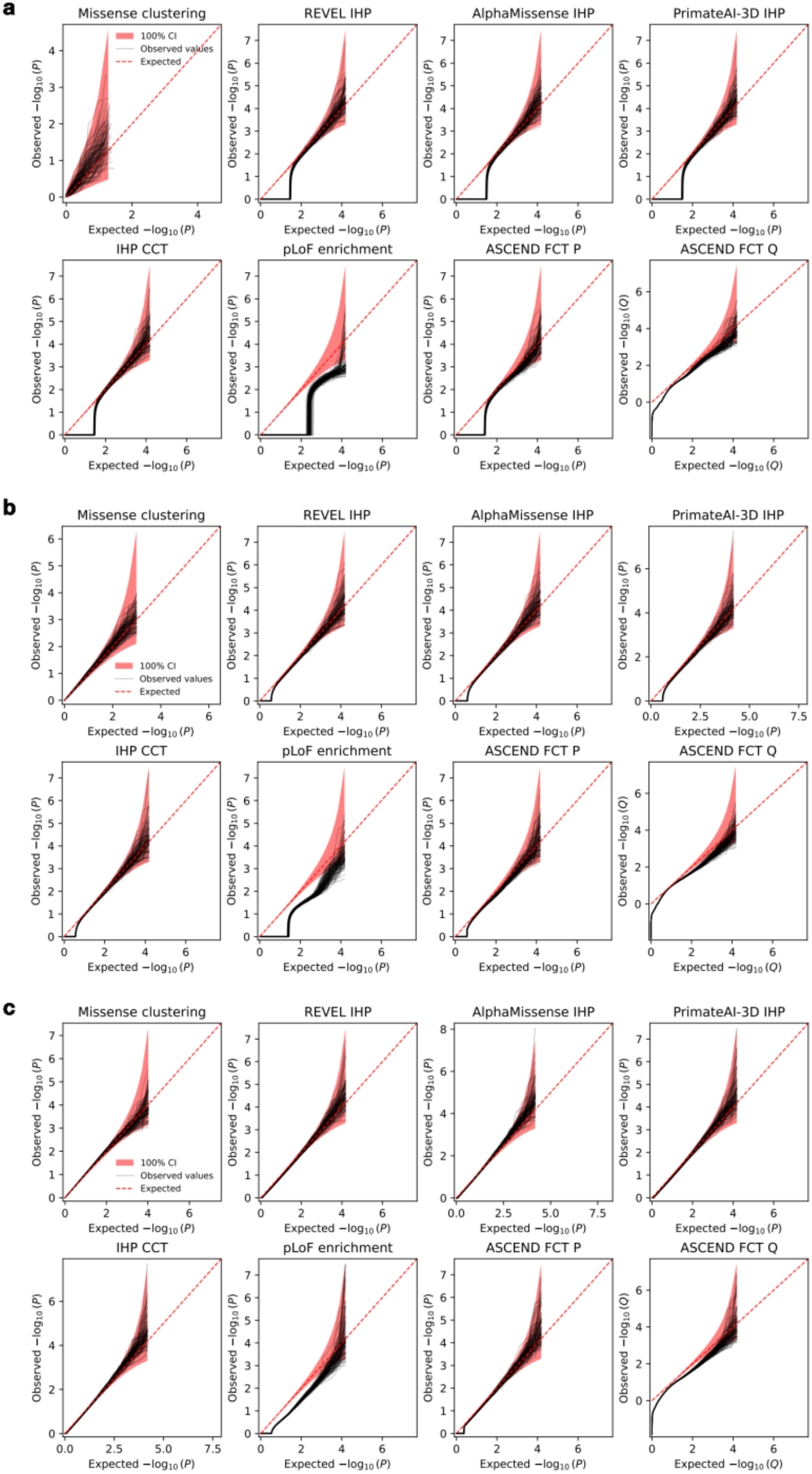
Calibration of ASCEND statistics on rare coding variants from gnomAD-v4.1. Quantile-Quantile plots of the individual ASCEND components and combined statistics obtained from 100 pseudo-datasets generated by randomly sampling (**a**) 1,000, (**b**) 10,000, and (**c**) 100,000 rare coding variants (allele frequency <0.01%) from gnomAD v4.1. Each panel shows the distributions of P-values for missense clustering, Irwin-Hall-Poisson (IHP) enrichment tests based on REVEL, AlphaMissense and PrimateAI-3D scores, Cauchy combination of IHP P-values (IHP CCT), pLoF enrichment, and combined ASCEND FCT P-values and Q-values. Black lines represent individual pseudo-datasets, dashed red lines indicate the uniform null expectation, and red shading indicates pointwise 99.9% confidence intervals under the uniform null.

