## Supplementary material for "Trio meta-analysis finds disease genes and quantifies diagnostic evidence": Suppl Text S1

Supplementary Text S1: Evidence supporting gene-disease association for candidate gene findings

**Overview	3**

**Evidence tiers	3**

Tier 1: Clinical evidence	3

Tier 2: Vertebrate model organism evidence	4

Tier 3: Other biological evidence	4

Tier 4: No additional supporting evidence	4

**Additional annotations	4**

**Sources of evidence	4**

**Candidate associations with NDD	5**

***ANXA9*	5**

***ARID4A*	5**

***ATF2*	7**

*ATRN*	8

*BRSK1*	9

***CAMK4*	11**

***CBX5*	12**

*EIF3B*	13

*FBXL19*	14

*GLYR1*	16

*GPR27*	17

***GPS2*	18**

***H2AC6*	19**

*H2AX*	20

***HDAC2*	21**

*IK*	22

*ING3*	23

***KBTBD7*	24**

*LATS1*	25

***MAEA*	26**

*MAP3K12*	27

*MAZ*	28

***MIDEAS*	30**

*MSI1*	30

*NCL*	32

*NLGN2*	33

***PPP6R3*	34**

*PRKCE*	35

***RAB14*	36**

*RARA*	37

*RING1*	38

***SEPTIN2*	39**

*SERPINA9*	40

***SLC18A3*	41**

*SLC39A8*	41

***SUMO2*	42**

*SUPT6H*	43

***THEGL* aka *SPMAP2L*	44**

*XPO1*	45

*ZNF207*	46

*ZNF483*	47

**Candidate associations with ASD (exome-wide)	48**

*AP2S1*	48

***GABRA1*	48**

*IGLL5*	50

***KCNQ3*	50**

*PBX1*	51

*POLE3*	53

***RAB17*	54**

***SATB2*	54**

*SMO*	55

*TCF4*	57

*TMEM184C*	59

*UBR5*	59

*VEZF1*	61

**Candidate associations with ASD (NDD-guided independent filtering)	62**

*SPAST*	62

*SOX11*	64

*PHF12*	65

**Candidate associations with CHD (exome-wide)	66**

*ALYREF*	66

*LHX2*	67

*KLF2*	68

*NR6A1*	69

*KLK4*	70

*DSCAML1*	71

**Candidate associations with CHD (NDD-guided independent filtering)	77**

*CHAMP1*	77

*DNM1L*	78

*FGF12*	80

*H1-4*	81

*RHOBTB2*	82

*SEPTIN2*	83

*NALCN*	84

**Candidate associations with DEE (exome-wide)	84**

*DLGAP4*	84

*RETREG2*	85

*EBF2*	86

*C1QTNF6*	87

*NEDD9*	88

**Candidate associations with DEE (NDD-guided independent filtering)	90**

*CHD7*	90

*FBN1*	91

*KDM3B*	92

*MFN2*	93

*SMC3*	94

*USP7*	96

**References	97**

### Overview

Here, we summarize evidence supporting gene-disease association for candidate genes identified through analyses of *de novo* enrichment in disease trio cohorts described in the Main Text. For each gene, we evaluated multiple lines of evidence, including phenotypic similarity among variant carriers from the cohorts, published clinical reports, reported model-organism phenotypes, biological function, pathway membership, clinical database annotations, and independent genetic association signals. For each candidate finding, this supplement provides an assessment of the evidence supporting association.

Candidate genes were assigned to one of four evidence tiers. Tiers reflect the strongest available line of evidence independent of the discovery statistic, with Tier 1 representing the strongest support and Tier 4 representing candidates for which we did not identify additional supporting evidence. Orthogonal annotations, such as function-based labels of association with clonal expansions in germline, prior statistical evidence for association with disease, or existing high-confidence clinical database labels, were recorded separately and did not by themselves determine tier assignment.

### Evidence tiers

#### Tier 1: Clinical evidence

Tier 1 genes have clinical evidence supporting association with the focal phenotype or a closely related presentation. Clinical evidence included one or more of the following: phenotypic similarity among carriers of qualifying variants within the analyzed cohorts, when phenotypic information was available; published clinical reports of individuals with heterozygous segregating or *de novo* variants in the candidate gene and phenotypes similar to those observed in the focal cohort; published case series describing genotype- and phenotype-matched individuals; additional phenotype-matched cases identified through GeneMatcher; and additional phenotype information obtained through communication with GeneMatcher submitters.

#### Tier 2: Vertebrate model organism evidence

Tier 2 genes lacked sufficient clinical evidence for Tier 1 assignment but had relevant phenotypes in vertebrate model organisms. This included, for example, full or partial knockout phenotypes in mouse or zebrafish models consistent with the focal human phenotype.

#### Tier 3: Other biological evidence

Tier 3 genes lacked Tier 1 or Tier 2 evidence but had other biological evidence consistent with gene-disease association. This included relevant phenotypes in non-vertebrate model organisms; membership in pathways or biological processes previously implicated in the focal phenotype; molecular or cellular functions plausibly related to the focal phenotype; “Definitive” or “Strong” associations for autosomal recessive disease mechanisms reported in OMIM, ClinGen or Gene2Phenotype, when consistent with the observed biology; and independent common-variant, rare-variant, or burden-test associations relevant to the focal phenotype. Expression in relevant tissues was considered auxiliary evidence and was not sufficient for Tier 3 assignment.

#### Tier 4: No additional supporting evidence

Tier 4 genes were candidate findings for which we did not identify supporting clinical, model organism, pathway, functional, or independent genetic evidence beyond the de novo enrichment signal reported in this study.

### Additional annotations

In addition to tier assignment, we report several additional annotations.

**Potential drivers of clonal expansions in germline tissues.** Although the primary analyses reported in the main text used conservative filtering to remove known or suspected drivers of germline clonal expansion and clonal hematopoiesis, we additionally flagged genes with biological functions potentially consistent with clonal expansion reported in Seplyarskiy et al., 2025. These annotations were used to aid interpretation of candidate findings and to highlight genes for which mutation rate misspecification may remain a concern.

**Prior statistical evidence.** We flagged genes with prior statistical evidence for association with the focal or related phenotype. This annotation was reserved for evidence from previous genetic association analyses, such as exome-wide or genome-wide burden tests, and was distinguished from purely phenotypic support reported in case reports or case series.

**Clinical database labels.** We also flagged genes with “Definitive” labels for Autosomal Dominant association in ClinGen and Gene2Phenotype.

### Sources of evidence

Evidence was collected from peer-reviewed studies, including clinical case reports and case series; abstracts accepted to the American Society of Human Genetics (ASHG) meeting from 2009 to 2023; GeneMatcher submissions with available phenotypic information; additional phenotype information obtained through communication with GeneMatcher submitters; mouse phenotypes from the International Mouse Phenotyping Consortium; zebrafish phenotypes from ZFIN; gene and phenotype descriptions in OMIM, ClinGen, and Gene2Phenotype; and independent genetic association studies, including common-variant, rare-variant, and burden test analyses.

### Candidate associations with NDD

#### *ANXA9*

**Description**. *ANXA9* encodes annexin A9, a divergent member of the annexin family of phospholipid-binding proteins. *ANXA9* is located at chromosome 1q21.3 and has been implicated in membrane organization and cellular signaling, although its specific role in neurodevelopment remains incompletely characterized.

**De novo variants in published datasets**. *de novo* variants observed in eligible published NDD cohorts:

| Chromosome | Position (hg38) | ref | alt | recurrence | cohort | annotation |
| --- | --- | --- | --- | --- | --- | --- |
| 1 | 150988108 | C | T | 1 | DDD13k | missense |
| 1 | 150983145 | C | T | 1 | GDX | loss-of-function |

**Clinical evidence**. No published clinical case reports or case series were identified linking *ANXA9* variants to neurodevelopmental disorders.

**Model organism evidence**. No model-organism evidence directly supporting a role for *ANXA9* in neurodevelopmental phenotypes was identified.

**Biological evidence**. *ANXA9* lies within a chromosome 1q21.3 region implicated by genome-wide association studies of melanoma risk. However, this association does not provide mechanistic evidence that *ANXA9* itself is causal at the locus, nor does it support a role for *ANXA9* in neurodevelopmental pathways. No additional biological evidence sufficient to support the candidate NDD association was identified.

**Interpretation**. Although de novo variants in *ANXA9* were observed in NDD cohorts, we did not identify additional supporting clinical, model-organism, pathway, functional, or independent genetic evidence sufficient for assignment to a higher evidence tier. These findings support designation of *ANXA9* as a **Tier 4 gene.**

#### *ARID4A*

**Description**. *ARID4A* encodes AT-rich interaction domain 4A, also known as *RBBP1*, a nuclear chromatin-associated protein that interacts with retinoblastoma-family proteins and participates in transcriptional regulation. *ARID4A* has been implicated in epigenetic regulation through effects on histone modifications, imprinting, and chromatin state (Wu et al., 2006; Wu et al., 2008; Yang et al., 2025).

**De novo variants in published datasets**. de novo variants observed in published NDD cohorts:

| Chromosome | Position (hg38) | ref | alt | recurrence | cohort | annotation |
| --- | --- | --- | --- | --- | --- | --- |
| 14 | 58330015 | C | G | 1 | DDD13k | missense |
| 14 | 58351265 | A | T | 1 | DDD13k | loss-of-function |
| 14 | 58364720 | G | T | 1 | DDD13k | missense |
| 14 | 58365102 | G | C | 1 | DDD13k | missense |
| 14 | 58306050 | C | G | 1 | GDX | missense |
| 14 | 58353719 | T | G | 1 | GDX | missense |
| 14 | 58360911 | A | G | 1 | GDX | missense |
| 14 | 58360962 | G | A | 1 | GDX | missense |
| 14 | 58361013 | C | G | 1 | GDX | missense |
| 14 | 58371931 | G | A | 1 | GDX | missense |
| 14 | 58318765 | G | T | 1 | RUMC2k | missense |

**Clinical evidence**. Limited human genetic evidence has been reported for *ARID4A* in neurodevelopmental or neuropsychiatric phenotypes. A heterozygous missense variant, *ARID4A* c.1231C>G (p.His411Asp), was reported in affected siblings with schizophrenia, suggesting a possible role in neuropsychiatric disease (Ren et al., 2022). In addition, a patient with multiple congenital anomalies, intellectual disability, neuroblastoma, hypoplasia of the corpus callosum, epilepsy, and developmental delay was reported to carry a de novo 14q23.1-q23.3 microdeletion; *ARID4A* was one of five deleted genes discussed as potentially contributing to the clinical presentation (Lehalle et al., 2014). These observations provide limited human support, and the available evidence is not sufficient to establish a gene-specific clinical association between heterozygous *ARID4A* variants and NDD.

**Model organism evidence**. Mouse studies support roles for *Arid4a* in developmentally important epigenetic and hematopoietic processes. *Arid4a*-deficient mice develop ineffective hematopoiesis followed by a chronic myelomonocytic leukemia-like myelodysplastic/myeloproliferative disorder and eventual transformation to acute myeloid leukemia, consistent with a role for *Arid4a* in hematopoietic homeostasis and epigenetic regulation (Wu et al., 2008). Combined *Arid4a* deficiency and *Arid4b* haploinsufficiency cause progressive male infertility, hypogonadism, and seminal vesicle agenesis or hypodysplasia, supporting partially redundant developmental functions of ARID4-family proteins (Wu et al., 2013). Deficiency of *Rbbp1*/*Arid4a* and *Rbbp1l1*/*Arid4b* also alters epigenetic modifications and suppresses an imprinting defect in the Prader-Willi/Angelman syndrome domain, further supporting a role in chromatin and imprinting regulation (Wu et al., 2006).

**Biological evidence**. *ARID4A* participates in chromatin regulation and transcriptional repression through interactions with retinoblastoma-family proteins and chromatin-modifying complexes. *Arid4a* loss in mouse bone marrow alters histone methylation states, including H3K4, H3K9, and H4K20 methylation, and affects Hox gene expression (Wu et al., 2008). More recent structural work has identified *ARID4A* and *ARID4B* as nucleosome-binding proteins, supporting a direct role in chromatin-associated regulation (Yang et al., 2025). These biological functions are plausibly relevant to developmental disease, although direct evidence for a neurodevelopmental mechanism remains limited.

**Interpretation**. *De novo* missense and loss-of-function variants in *ARID4A* were observed in NDD cohorts. Human evidence is limited and includes a reported schizophrenia-associated missense variant and a syndromic microdeletion case in which *ARID4A* was one of several deleted genes. Model-organism and biological studies support roles for *ARID4A* in chromatin regulation, imprinting, hematopoiesis, and developmentally important gene-expression programs, but do not provide strong direct neurodevelopmental evidence. In the absence of sufficient clinical or vertebrate model-organism evidence for a higher tier, the available biological evidence supports designation of *ARID4A* as a **Tier 3 gene for association with NDD**.

#### *ATF2*

**Description**. *ATF2* encodes activating transcription factor 2, a stress-responsive transcription factor that integrates extracellular and intracellular signals through phosphorylation by stress-activated kinases, including JNK and p38, and by DNA-damage-response kinases such as *ATM* and *ATR*. *ATF2* regulates transcriptional programs involved in cellular stress responses, DNA-damage signaling, inflammation, and cell survival (Watson et al., 2017; Bhoumik et al., 2005). *ATF2* can have tissue- and context-dependent roles, including oncogenic or tumor-suppressive activity depending on cellular context and subcellular localization (Bhoumik et al., 2008; Lau et al., 2012).

**De novo variants in published datasets**. de novo variants observed in published NDD cohorts:

| Chromosome | Position (hg38) | ref | alt | recurrence | cohort | annotation |
| --- | --- | --- | --- | --- | --- | --- |
| 2 | 175093127 | C | G | 1 | GDX | missense |
| 2 | 175093160 | A | C | 1 | GDX | missense |
| 2 | 175114040 | G | A | 1 | GDX | missense |
| 2 | 175118318 | A | G | 1 | GDX | missense |
| 2 | 175121530 | T | C | 1 | GDX | missense |

**Clinical evidence**. No published clinical case reports or case series were identified linking germline *ATF2* variants to neurodevelopmental disorders.

**Model organism evidence**. Experimental studies in mouse and cellular models support roles for *ATF2* in neurological injury and neuroinflammatory pathways. In a kainic acid-induced epilepsy model, *ATF2* knockdown reduced pro-inflammatory microglial polarization, enhanced anti-inflammatory microglial polarization, decreased neuroinflammatory cytokine expression, and attenuated hippocampal injury (Huang et al., 2025a). In a sepsis-associated encephalopathy model, *OGT*-mediated O-GlcNAcylation of *ATF2* protected against microglial pyroptosis and secondary neuronal injury, whereas *OGT* deficiency exacerbated microglial pyroptosis and cognitive impairment (Yao et al., 2025). These studies support involvement of *ATF2*-regulated pathways in brain injury, neuroinflammation, and seizure-related phenotypes.

**Biological evidence**. *ATF2* functions as a stress-responsive transcription factor downstream of MAPK, DNA-damage, and inflammatory signaling pathways. It participates in transcriptional regulation, DNA-damage response, apoptosis, and immune or inflammatory responses (Watson et al., 2017; Bhoumik et al., 2005; Bhoumik et al., 2008). These functions provide biological plausibility for involvement in neurological disease processes, particularly through neuroinflammatory and stress-response mechanisms.

**Interpretation**. *De novo* missense variants in *ATF2* were observed in NDD cohorts. No direct human clinical evidence linking germline *ATF2* variants to NDD was identified. However, vertebrate models and experimental evidence implicate *ATF2* in seizure-related neuroinflammation, microglial activation, neuronal injury, and cognitive impairment in disease models, and the gene has broad biological roles in stress-responsive transcriptional regulation. In the absence of sufficient clinical evidence for Tier 1 designation, the available vertebrate experimental and biological evidence supports designation of *ATF2* as a **Tier 2 gene for association with NDD**.

#### *ATRN*

**Description.** *ATRN* encodes attractin, a large glycoprotein with membrane-bound and secreted isoforms generated through alternative splicing. Attractin participates in cell adhesion, immune regulation, pigmentation, and energy homeostasis, and is required for normal central nervous system myelination and maintenance. *ATRN* is expressed in multiple brain regions, and loss of *Atrn* function in rodents causes hypomyelination, spongiform neurodegeneration, and neurological abnormalities (Tang et al., 2000; Kuramoto et al., 2001; Gunn et al., 2001).

***De novo* variants in published datasets.** *De novo* coding variants observed in published NDD cohorts:

| **Chromosome** | **Position (hg38)** | **ref** | **alt** | **recurrence** | **cohort** | **annotation** |
| --- | --- | --- | --- | --- | --- | --- |
| 20 | 3471160 | C | T | 1 | DDD13k | missense |
| 20 | 3549197 | C | T | 1 | DDD13k | missense |
| 20 | 3560906 | G | A | 1 | DDD13k | loss-of-function |
| 20 | 3565393 | A | T | 1 | DDD13k | missense |
| 20 | 3583922 | G | A | 1 | DDD13k | missense |
| 20 | 3471139 | G | A | 1 | GDX | missense |
| 20 | 3563238 | G | A | 1 | GDX | missense |
| 20 | 3563319 | A | G | 1 | GDX | missense |

**Clinical evidence.** Shahrour et al. reported two siblings from a consanguineous family with hypomyelinating leukodystrophy carrying a homozygous *ATRN* splice-site variant, c.3068+5G>A. Analysis of patient-derived cDNA demonstrated aberrant splicing with insertion of an intronic sequence and predicted premature termination of attractin. This finding provides direct human evidence linking *ATRN* disruption to a neurological disorder involving abnormal CNS myelination (Shahrour et al., 2017). However, the reported disease mechanism was autosomal recessive, and therefore does not establish pathogenicity of heterozygous *ATRN* variants.

Additional limited clinical evidence comes from a developmental delay/intellectual disability cohort in which a patient carried a *de novo* multigene copy-number variant encompassing *ATRN* and several neighboring genes. The variant was classified as a variant of uncertain significance and did not establish an *ATRN*-specific association (Türkyılmaz et al., 2021). No published patient series establishing a dominant neurodevelopmental disorder caused by heterozygous *ATRN* sequence variants was identified.

**Model organism evidence.** Vertebrate model-organism evidence supports a role for *ATRN* in neurological development and maintenance. Spontaneous loss-of-function mutations in the mouse *Atrn* gene cause abnormal CNS myelination, progressive spongiform vacuolation, tremor, and altered locomotor behavior. The severity of neurological abnormalities correlates with residual *Atrn* expression, supporting a loss-of-function mechanism (Bronson et al., 2001; Gunn et al., 2001). Similarly, zitter rats carrying a recessive *Atrn* splice-site mutation develop hypomyelination, CNS vacuolation, early-onset tremor, and progressive motor impairment. Transgenic expression of membrane-bound attractin rescues the neurological phenotype, whereas expression of the secreted isoform does not (Kuramoto et al., 2001).

More recent experiments using CRISPR/Cas9-generated *Atrn*-G505C knock-in rats demonstrated impaired spatial learning and memory and reduced locomotor activity (Li et al., 2021). Subsequent experiments identified working-memory impairment and reduced myelin basic protein expression in the hippocampus and cerebellum. Importantly, heterozygous mutant rats also showed reduced myelin basic protein levels and impaired working-memory performance compared with wild-type animals, although their behavioral deficits were less severe than those of homozygous mutants (Liu et al., 2023b). These findings suggest that some neurological consequences of *ATRN* perturbation may be detectable in heterozygous animals, although they do not establish a dominant human disease mechanism.

Additional vertebrate developmental evidence comes from zebrafish, where maternal *Atrn* disruption impairs epiboly through altered actomyosin organization during embryonic development (Sun et al., 2017). Systematic IMPC phenotyping also identifies significant behavioral/neurological abnormalities in *Atrn* knockout mice.

**Biological evidence.** *ATRN* participates in several processes relevant to neuronal function and survival. Experimental studies implicate attractin in maintaining CNS myelin integrity, mitochondrial homeostasis, and protection against neuronal injury. In neuronal cell models, reduced *Atrn* expression exacerbates neurotoxin-induced cell death, whereas attractin overexpression protects neurons against mitochondrial injury and apoptosis (Paz et al., 2007). The reduction of myelin basic protein in *Atrn*-mutant rats provides additional mechanistic support for a role in CNS myelination and cognitive function (Li et al., 2021; Liu et al., 2023b).

*ATRN* also interacts with *ALKBH4* to regulate actin demethylation and actomyosin assembly during zebrafish embryogenesis, supporting a broader role in developmental cell organization and morphogenesis (Sun et al., 2017). Together, these observations provide biological plausibility for neurological consequences of *ATRN* disruption.

**Interpretation.** *De novo* missense and loss-of-function variants in *ATRN* were observed in NDD cohorts. Published human evidence links biallelic *ATRN* loss of function to hypomyelinating leukodystrophy, while extensive rodent studies demonstrate neurological abnormalities including hypomyelination, neurodegeneration, tremor, and impaired learning and memory. The observation of cognitive and myelination-related abnormalities in heterozygous *Atrn*-mutant rats provides additional support for neurological effects of monoallelic *ATRN* perturbation. In the absence of sufficient clinical evidence for Tier 1 designation, the strong and directly relevant vertebrate model-organism findings support designation of *ATRN* as a **Tier 2 gene** for association with NDD.

#### *BRSK1*

**Description.** *BRSK1* encodes brain-specific serine/threonine kinase 1, also known as *SAD-B*, an AMP-activated protein kinase (AMPK)-related kinase that is preferentially expressed in the nervous system. Together with its paralog *BRSK2* (*SAD-A*), *BRSK1* regulates neuronal polarization, axon development, presynaptic vesicle dynamics, neurotransmitter release, and mitochondrial organization. *BRSK1* is activated by *LKB1*-dependent phosphorylation and contributes to the establishment of neuronal polarity and maintenance of synaptic function (Kishi et al., 2005; Inoue et al., 2006; Barnes et al., 2007; Watabe et al., 2016).

***De novo* variants in published datasets.** *De novo* variants observed in published NDD cohorts:

| **Chromosome** | **Position (hg38)** | **ref** | **alt** | **recurrence** | **cohort** | **annotation** |
| --- | --- | --- | --- | --- | --- | --- |
| 19 | 55289556 | G | T | 1 | DDD13k | loss-of-function |
| 19 | 55303667 | A | AC | 1 | DDD13k | loss-of-function |
| 19 | 55287075 | A | T | 1 | GDX | loss-of-function |
| 19 | 55301651 | G | A | 1 | GDX | missense |

**Clinical evidence.** Recent human genetic studies establish an association between heterozygous *BRSK1* variants and neurodevelopmental disorders with or without epilepsy.

Zhang et al. identified six distinct heterozygous *BRSK1* variants in seven unrelated probands from a cohort of 394 individuals with unexplained epilepsy. Five variant occurrences were de novo, and additional variants were inherited, including one from a mother affected by epilepsy. The reported variants included two frameshift variants, one nonsense variant, and three missense variants. All seven probands presented with epilepsy, with variable additional features including global developmental delay, intellectual or motor developmental delay, autism spectrum disorder, and attention-deficit/hyperactivity disorder. Some individuals had abnormal brain MRI findings, including a thin corpus callosum and white-matter abnormalities. Functional experiments demonstrated an absence of detectable *BRSK1* protein for the tested truncating variants and reduced protein abundance for one missense variant, supporting a loss-of-function disease mechanism (Zhang et al., 2025).

Independently, Deng et al. reported 10 affected individuals from seven unrelated families harboring rare heterozygous *BRSK1* variants, identified through the Texome Project and GeneMatcher. The reported clinical spectrum included developmental delay, intellectual disability, autism, attention-deficit/hyperactivity disorder, anxiety, and epilepsy, with substantial phenotypic variability. Notably, epilepsy was reported in only two individuals, indicating that seizures are not an obligatory feature of the associated neurodevelopmental disorder. The cohort included multiple *de novo* variants and familial segregation of a nonsense variant, p.Gln428Ter, from an affected father to three affected children with variable developmental phenotypes. Functional analysis of three patient-associated missense variants, p.Ile202Val, p.Arg237Cys, and p.Thr406Ile, demonstrated partial loss of function in a *Drosophila* complementation assay (Deng et al., 2026).

Together, the independent clinical series, recurrent identification of de novo and segregating variants, and supporting functional studies provide substantial evidence for an autosomal dominant *BRSK1*-associated neurodevelopmental disorder. *BRSK1* has also been included in clinical gene panels for intellectual disability and epilepsy, including PanelApp Australia and Genomics England PanelApp.

**Model organism evidence.** Strong vertebrate model-organism evidence supports a role for *BRSK1* in neurological development and function. Early experiments demonstrated that combined loss of *Brsk1* and *Brsk2* in mice causes severe defects in neuronal polarization, including failure to establish distinct axons and dendrites, abnormalities in cortical axon projections, and perinatal lethality. In contrast, single-gene knockout mice were viable and lacked the severe neuronal polarization phenotype observed in double knockouts, suggesting partial functional redundancy between the two kinases (Kishi et al., 2005; Barnes et al., 2007).

**Biological evidence.** *BRSK1* is a central regulator of neuronal polarity and presynaptic function. The *LKB1*–SAD kinase pathway is required for the specification of axons during cortical development, and *BRSK1*/*BRSK2* activity regulates microtubule-associated proteins important for neuronal morphology and axonal organization (Kishi et al., 2005; Barnes et al., 2007). At mature synapses, *BRSK1* associates with synaptic vesicles and presynaptic active-zone proteins and regulates neurotransmitter release. Loss of *SAD-B* in mice alters hippocampal presynaptic vesicle dynamics and impairs hippocampus-dependent contextual fear memory (Inoue et al., 2006; Watabe et al., 2016).

**Interpretation.** *De novo* loss-of-function and missense variants in *BRSK1* were observed in NDD cohorts. Two independent published clinical studies identify heterozygous *BRSK1* variants in individuals with overlapping neurodevelopmental phenotypes, including developmental delay, intellectual disability, autism, behavioral abnormalities, and epilepsy. The presence of de novo and familial segregating variants, together with functional evidence supporting loss of *BRSK1* activity, provides strong support for an autosomal dominant disease mechanism, which supports designation of *BRSK1* as a **Tier 1 gene** for association with NDD.

#### *CAMK4*

**Description**. *CAMK4* encodes calcium/calmodulin-dependent protein kinase IV, a serine/threonine kinase that mediates calcium-activated signaling and regulates transcriptional programs through phosphorylation of downstream effectors, including *CREB* and other activity-dependent transcription factors. *CAMK4* has established roles in neuronal signaling, synaptic plasticity, immune-cell differentiation, and cellular stress-response pathways (Ho et al., 2000; Koga et al., 2018).

**De novo variants in published datasets**. de novo variants observed in published NDD cohorts:

| **Chromosome** | **Position (hg38)** | **ref** | **alt** | **recurrence** | **cohort** | **annotation** |
| --- | --- | --- | --- | --- | --- | --- |
| 5 | 111482884 | A | G | 1 | GDX | missense |
| 5 | 111482909 | A | C | 1 | GDX | missense |
| 5 | 111482917 | A | G | 1 | GDX | missense |
| 5 | 111482927 | G | C | 1 | GDX | missense |
| 5 | 111484116 | G | C | 1 | GDX | missense |

**Clinical evidence**. *De novo CAMK4* variants have been reported in individuals with neurodevelopmental phenotypes accompanied by hyperkinetic movement disorders. Zech et al. described an individual with a *de novo CAMK4* splice-site variant and a phenotype including milestone delay, intellectual disability, autism, ataxia, and severe generalized dystonia with mixed hyperkinetic movements. Functional analyses supported a gain-of-function effect, with constitutive *CAMK4* activity despite a variant predicted to disrupt normal splicing (Zech et al., 2018).

Additional reports have described *CAMK4*-related hyperkinetic movement disorder with overlapping neurodevelopmental features, including developmental delay or intellectual disability, autism or autistic features, tremor, dystonia, chorea, and athetoid movements (Alawneh et al., 2023; Zech et al., 2021). A recent review summarized three likely pathogenic *CAMK4* variants in individuals with hyperkinetic movement disorder and comorbid neurological symptoms, including autism spectrum disorder, and discussed convergence of *CAMK4* with autism-associated signaling pathways (Kaiser et al., 2025). Together, these observations (coupled with the fact that only missense *de novo* variants were observed) support *CAMK4* as a candidate monogenic neurodevelopmental and movement-disorder gene.

**Model organism evidence**. Experimental studies support roles for *CAMK4* in neurological and immune-related phenotypes. *Camk4*-null mice have been reported to show locomotor defects consistent with altered cerebellar function (Ribar et al., 2000). *CAMKK2*-*CAMK4* signaling regulates transferrin trafficking and iron homeostasis, and loss of *CAMK4* alters transferrin turnover and iron-related pathways in mouse cerebellum and liver, providing a potential link to neuronal vulnerability and cognitive dysfunction (Sabbir, 2020). Additional disease-model studies implicate *CAMK4* in seizure-related inflammation, immune-cell differentiation, and neuroinflammatory pathways (Koga et al., 2014; Liu et al., 2019).

**Biological evidence**. *CAMK4* is a calcium/calmodulin-dependent kinase that links calcium signaling to transcriptional regulation. It phosphorylates transcriptional regulators involved in neuronal activity-dependent gene expression and has established functions in memory consolidation, synaptic plasticity, immune-cell differentiation, and inflammatory signaling. These functions provide biological plausibility for the neurodevelopmental, behavioral, and movement-disorder phenotypes reported in individuals with *CAMK4* variants.

**Interpretation**. *De novo* missense variants in *CAMK4* were observed in NDD cohorts. Published human reports identify *de novo CAMK4* variants in individuals with developmental delay or intellectual disability, autism or autistic features, and hyperkinetic movement disorders including dystonia and chorea. Functional data support gain-of-function effects for at least one reported variant, and model-organism and biological evidence implicate *CAMK4* in calcium-dependent neuronal signaling, cerebellar function, synaptic plasticity, and neuroinflammatory pathways. Therefore, we designated *CAMK4* as a **Tier 1 gene for association with NDD.**

#### *CBX5*

**Description**. *CBX5,* also known as heterochromatin protein 1 alpha (HP1α), encodes a chromatin-associated protein that recognizes histone H3 lysine 9 methylation and contributes to heterochromatin organization, chromatin compaction, and transcriptional repression. *CBX5* belongs to the HP1 subfamily of chromobox proteins, together with *CBX1*/HP1β and *CBX3*/HP1γ. CBX-family proteins have broad roles in epigenetic regulation, cell-cycle control, genome stability, stem-cell biology, and tissue differentiation (van Wijnen et al., 2021).

**De novo variants in published datasets**. de novo variants observed in eligible published NDD cohorts:

| **Chromosome** | **Position (hg38)** | **ref** | **alt** | **recurrence** | **cohort** | **annotation** |
| --- | --- | --- | --- | --- | --- | --- |
| 12 | 54241889 | C | T | 1 | DDD13k | missense |
| 12 | 54241905 | C | A | 1 | DDD13k | missense |
| 12 | 54246159 | A | C | 1 | GDX | missense |
| 12 | 54252189 | C | A | 1 | GDX | missense |

**Clinical evidence**. No published clinical case reports or case series were identified linking germline *CBX5* variants to neurodevelopmental disorders. DECIPHER reports two patients with terms: “Abnormality of head or neck”, “Abnormality of the musculoskeletal system” and “Abnormality of the nervous system”. We deemed it not specific enough for a Tier 1 designation, however treated it as auxiliary evidence.

**Model organism evidence**. Vertebrate model-organism evidence supports a developmental role for *Cbx5*. Systematic mouse phenotyping from the International Mouse Phenotyping Consortium reports multiple abnormal phenotypic categories for *Cbx5*, including behavioral, craniofacial, growth/size/body, and skeletal phenotypes, in addition to other developmental and physiological findings. These phenotypes are relevant to the broad NDD umbrella phenotype because they implicate *Cbx5* in organismal development, growth, craniofacial patterning, skeletal morphology, and behavior.

Additional experimental evidence supports an essential cellular role for *CBX5*/HP1α in chromosome stability and mitotic integrity. Conditional loss of *Cbx5* in mouse embryonic fibroblasts resulted in mitotic chromosomal instability, including anaphase or telophase chromatin bridges, micronuclei formation, and defective centromeric localization of HP1α (Williams et al., 2019). These findings are consistent with a broader role for *CBX5* in genome organization and faithful chromosome segregation, although they do not by themselves establish a specific neurodevelopmental phenotype.

**Biological evidence**. *CBX5*/HP1α is a core component of H3K9 methylation-associated heterochromatin. Through its chromodomain and chromoshadow domain, *CBX5* contributes to recognition of H3K9-methylated chromatin, chromatin compaction, recruitment of chromatin-associated factors, and maintenance of repressive chromatin states. These functions are broadly relevant to development because H3K9me3-associated heterochromatin regulates cell identity, lineage restriction, genome stability, and developmental gene-expression programs (van Wijnen et al., 2021; Williams et al., 2019).

**Interpretation**. *De novo* missense variants in *CBX5* were observed in NDD cohorts. No direct human clinical evidence linking germline *CBX5* variants to NDD was identified. However, systematic mouse phenotyping reports behavioral, craniofacial, growth, and skeletal abnormalities for *Cbx5*, and experimental studies support a role for *CBX5*/HP1α in chromosome stability and heterochromatin organization. Together, the vertebrate model-organism phenotypes and biological evidence support designation of *CBX5* as a **Tier 2 gene for association with NDD**.

#### *EIF3B*

**Description.** *EIF3B* encodes eukaryotic translation initiation factor 3 subunit B, a core structural and functional component of the eIF3 complex, which coordinates translation initiation by recruiting mRNA to the 40S ribosomal subunit and facilitating assembly of the translation preinitiation complex. *EIF3B* contains an RNA recognition motif and participates in interactions between the eIF3 complex and the ribosome, contributing to mRNA scanning and start-codon recognition (Simonetti et al., 2016). *EIF3B* is broadly expressed and is essential for protein synthesis, cellular proliferation, and early embryonic development. Recent human genetic studies have associated heterozygous loss-of-function variants in *EIF3B* with a syndromic disorder involving congenital heart defects, craniofacial abnormalities, and variable neurodevelopmental phenotypes (Erkut et al., 2025).

**De novo variants in published datasets.** De novo variants observed in published NDD cohorts:

| **Chromosome** | **Position (hg38)** | **ref** | **alt** | **recurrence** | **cohort** | **annotation** |
| --- | --- | --- | --- | --- | --- | --- |
| 7 | 2363089 | G | A | 1 | GDX | missense |
| 7 | 2363660 | C | T | 1 | GDX | missense |
| 7 | 2369613 | C | A | 1 | GDX | loss-of-function |
| 7 | 2376953 | G | A | 1 | GDX | missense |
| 7 | 2376954 | A | G | 1 | GDX | missense |
| 7 | 2376986 | C | T | 1 | GDX | missense |

**Clinical evidence.** Erkut et al. reported 14 unrelated individuals carrying heterozygous *EIF3B* variants, identified through genome or exome sequencing and international matchmaking. The cohort included ten individuals with predicted loss-of-function sequence variants, one with a de novo multigene deletion encompassing *EIF3B*, one with a *de novo* splice-acceptor variant, one with a *de novo* splice-donor-region variant, and one with a *de novo* missense variant. Most variants were *de novo* when parental testing was available, although two truncating variants were maternally inherited, with no relevant clinical phenotype reported in the mothers (Erkut et al., 2025).

The clinical phenotype was variable and predominantly characterized by congenital cardiac malformations, craniofacial abnormalities, and neurodevelopmental features. Eleven of fourteen individuals had congenital heart defects, including four with tetralogy of Fallot, while eleven exhibited craniofacial differences. Neurodevelopmental abnormalities were reported in eight individuals, including developmental delay, speech and language delay, intellectual disability, and learning difficulties. Behavioral features included autism spectrum disorder and attention-deficit/hyperactivity disorder. Some individuals had microcephaly, hearing loss, cleft lip or palate, and additional congenital anomalies. Neurodevelopmental manifestations were generally milder than the cardiovascular and craniofacial phenotypes and were not observed in all individuals (Erkut et al., 2025).

**Model organism evidence.** Vertebrate model-organism studies support an essential developmental role for *EIF3B*. Koyanagi-Katsuta et al. generated mice carrying a disruption of the *Eif3b* gene, then designated p116, and demonstrated early embryonic lethality in homozygous mutants. Homozygous mutant embryos were almost entirely absent by the blastocyst stage, indicating that *Eif3b* is required for preimplantation development (Koyanagi-Katsuta et al., 2002). Subsequent experimental studies confirmed that *Eif3b* depletion in mouse zygotes impairs blastocyst formation and that reduced *Eif3b* expression in mouse embryonic stem cells inhibits proliferation, with restoration of *Eif3b* expression rescuing the cellular phenotype (Han et al., 2020).

More directly relevant vertebrate evidence comes from zebrafish. Erkut et al. generated loss-of-function mutations in *eif3ba*, one of two zebrafish orthologs of *EIF3B*. Homozygous mutants exhibited severe developmental abnormalities, including hypoplastic and elongated cardiac structures, impaired cardiac function, pericardial edema, absent craniofacial cartilage, reduced eye size, coloboma, and embryonic lethality. Importantly, analysis using pan-neuronal immunostaining demonstrated significantly reduced brain size in homozygous *eif3ba* mutants compared with wild-type or heterozygous siblings, providing direct evidence for a role in vertebrate brain development. Heterozygous mutants did not exhibit overt developmental abnormalities, indicating that the zebrafish model does not fully recapitulate the proposed human haploinsufficiency phenotype (Erkut et al., 2025).

**Biological evidence.** *EIF3B* is a central component of the eIF3 translation initiation complex, which coordinates recruitment of mRNA and initiation factors to the small ribosomal subunit. Structural studies demonstrated that *EIF3B* undergoes rearrangement during translation initiation, relocating toward the intersubunit face of the 40S ribosome following mRNA attachment and contributing to proper initiation complex organization (Simonetti et al., 2016). *EIF3B* is highly constrained against loss-of-function variation in humans, consistent with its essential role in translation and cellular homeostasis (Erkut et al., 2025).

**Interpretation.** *De novo* missense and loss-of-function variants in *EIF3B* were observed in NDD cohorts. Published human evidence identifies heterozygous *EIF3B* variants in 14 unrelated individuals with a syndromic developmental disorder characterized primarily by congenital heart defects, craniofacial abnormalities, and variable neurodevelopmental manifestations, including developmental delay, intellectual disability, autism, and behavioral abnormalities. Multiple de novo loss-of-function variants support haploinsufficiency as a likely disease mechanism. Vertebrate model-organism studies independently demonstrate that *EIF3B* disruption causes severe developmental defects, including reduced brain size in zebrafish, while molecular studies establish an essential role in translation initiation and embryonic development. The gene-specific human genetic findings provide sufficient clinical evidence to support designation of *EIF3B* as a **Tier 1 gene** for association with NDD.

#### *FBXL19*

**Description.** *FBXL19* encodes F-box and leucine-rich repeat protein 19, a protein with roles in ubiquitin-mediated protein regulation and transcriptional control. *FBXL19* recognizes unmethylated CpG islands through its ZF-CxxC domain and recruits the CDK-Mediator complex to developmental gene promoters, facilitating transcriptional activation during cell differentiation (Dimitrova et al., 2018; Feldmann et al., 2020).

***De novo* variants in published datasets.** *De novo* variants observed in published NDD cohorts:

| **Chromosome** | **Position (hg38)** | **ref** | **alt** | **recurrence** | **cohort** | **annotation** |
| --- | --- | --- | --- | --- | --- | --- |
| 16 | 30925855 | A | G | 1 | DDD13k | missense |
| 16 | 30925897 | T | A | 1 | DDD13k | missense |
| 16 | 30930175 | G | A | 1 | GDX | missense |
| 16 | 30930284 | G | A | 1 | GDX | missense |
| 16 | 30947146 | C | T | 1 | GDX | loss-of-function |
| 16 | 30930331 | C | T | 1 | RUMC2k | missense |

**Clinical evidence.** No published clinical case series establishing an association between heterozygous *FBXL19* sequence variants and NDD was identified. A conference abstract presented at ASHG 2018 included *FBXL19* among prioritized candidate NDD genes, but did not provide individual-level genotype–phenotype information. A subsequent analysis of NDD-associated copy-number variants identified *FBXL19* as a predicted dosage-sensitive gene within the 16p11.2 susceptibility region, although the gene did not achieve Bonferroni significance in the independent CNV burden analysis. Because the associated CNVs involve multiple genes, these findings do not establish a gene-specific clinical association (Azidane et al., 2024).

**Model organism evidence.** Mouse studies demonstrate that *FBXL19* is required for embryonic development. Homozygous deletion of its CpG-binding domain causes embryonic lethality around E10.5, accompanied by growth retardation and abnormal craniofacial, cardiac, and limb development (Dimitrova et al., 2018). More recently, Chen et al. demonstrated that *FBXL19* knockdown in the hypothalamic paraventricular nucleus induces depression-like behavioral abnormalities in mice through increased CBP-dependent corticotropin-releasing hormone expression. Conversely, *FBXL19* overexpression attenuated stress-induced behavioral abnormalities (Chen et al., 2026).

**Biological evidence.** *FBXL19* recruits CDK-Mediator to CpG island promoters, priming developmental genes for transcriptional activation during lineage commitment. Disruption of this mechanism impairs developmental gene expression in mouse embryonic stem cells (Dimitrova et al., 2018; Feldmann et al., 2020). Additional evidence comes from a study of cortical neurogenesis identifying *FBXL19* among proteins interacting with *MED13L*, a chromatin-regulatory protein implicated in a well-established neurodevelopmental disorder (Li et al., 2025b).

**Interpretation.** *De novo* missense and loss-of-function variants in *FBXL19* were observed in NDD cohorts. Although gene-specific human clinical evidence is lacking, mouse studies demonstrate essential roles for *FBXL19* in embryonic development and regulation of neurological function, including depression-like behavioral abnormalities following brain-specific *FBXL19* knockdown. Its involvement in developmental transcriptional regulation and interaction with *MED13L* provide additional biological plausibility for an NDD association. In the absence of sufficient clinical evidence for Tier 1 designation, the vertebrate developmental and behavioral phenotypes support designation of *FBXL19* as a **Tier 2 gene** for association with NDD.

#### *GLYR1*

**Description.** *GLYR1*, also known as *NPAC* or *NDF*, encodes a chromatin-associated protein involved in transcriptional regulation. *GLYR1* recognizes histone H3K36me3 through its PWWP domain, stimulates *LSD2*/*KDM1B*-mediated histone demethylation, and facilitates RNA polymerase II transcription through nucleosomes. It also regulates transcriptional elongation and pluripotency in embryonic stem cells (Fang et al., 2013; Fei et al., 2018; Yu et al., 2022).

***De novo* variants in published datasets.** *De novo* variants observed in published NDD cohorts:

| **Chromosome** | **Position (hg38)** | **ref** | **alt** | **recurrence** | **cohort** | **annotation** |
| --- | --- | --- | --- | --- | --- | --- |
| 16 | 4811247 | G | A | 1 | DDD13k | loss-of-function |
| 16 | 4812235 | CT | C | 2 | DDD13k | loss-of-function |
| 16 | 4821421 | G | C | 1 | DDD13k | missense |
| 16 | 4805271 | C | T | 1 | GDX | missense |
| 16 | 4832908 | A | T | 1 | GDX | missense |
| 16 | 4847231 | A | T | 1 | GDX | missense |

**Clinical evidence.** Published human evidence primarily supports an association between *GLYR1* and congenital heart disease. Gonzalez-Teran et al. identified a de novo heterozygous *GLYR1* missense variant, p.Pro496Leu, in an individual with complex congenital heart defects. Functional experiments demonstrated that the variant disrupted the interaction between *GLYR1* and *GATA4*, impairing cardiac developmental gene regulation (Gonzalez-Teran et al., 2022). Subsequently, Liang et al. reported a heterozygous frameshift variant segregating in four affected family members with atrial or ventricular septal defects (Liang et al., 2024).

Limited neurological evidence comes from a study of primary complex motor stereotypies that identified a damaging de novo *GLYR1* variant, although *GLYR1* was not independently established as a significant disease-associated gene (Fernandez et al., 2023). No published case series establishing a heterozygous *GLYR1*-associated neurodevelopmental disorder was identified.

**Model organism evidence.** Mouse studies support a role for *GLYR1* in developmental processes. A knock-in mouse model carrying the CHD-associated *Glyr1* p.Pro495Leu variant showed increased postnatal lethality, while homozygous mice exhibited ventricular septal defects. Cardiac abnormalities were also observed in mice carrying the *Glyr1* variant in combination with *Gata4* haploinsufficiency (Gonzalez-Teran et al., 2022).

Systematic IMPC phenotyping reports impaired pupillary reflexes and abnormal iris morphology in homozygous *Glyr1* knockout mice, alongside skeletal, renal, and immune abnormalities. Although impaired pupillary reflexes are classified as a neurological/behavioral phenotype, the accompanying iris abnormality suggests that the finding may reflect an ocular defect rather than neurological dysfunction. No convincing vertebrate model-organism phenotype directly supporting neurodevelopmental impairment was identified.

**Biological evidence.** *GLYR1* is a chromatin regulator involved in transcriptional elongation and histone modification. *GLYR1* interacts with *LSD2*/*KDM1B* to promote H3K4 demethylation and facilitates transcription through nucleosomes (Fang et al., 2013; Fei et al., 2018). Experimental depletion of *GLYR1* in mouse embryonic stem cells impairs maintenance of pluripotency and alters expression of developmental genes, supporting a role in cell differentiation and developmental transcriptional regulation (Yu et al., 2022). *GLYR1* also interacts with *GATA4* and regulates cardiac developmental gene expression, providing a mechanism for the reported congenital heart phenotypes (Gonzalez-Teran et al., 2022).

**Interpretation.** *De novo* missense and loss-of-function variants in *GLYR1* were observed in NDD cohorts. Published human evidence supports a role for *GLYR1* in congenital heart disease, while neurological evidence remains limited. In the absence of sufficient clinical or neurodevelopmentally relevant vertebrate model-organism evidence for a higher tier, the available biological evidence supports designation of *GLYR1* as a Tier 3 gene for association with NDD.

#### *GPR27*

**Description.** *GPR27*, also known as *SREB1*, encodes an evolutionarily conserved orphan G protein-coupled receptor expressed predominantly in the central nervous system. *GPR27* belongs to the superconserved receptors expressed in brain (SREB) family, together with *GPR85* and *GPR173*, and has been implicated in neuronal signaling, lipid metabolism, and regulation of insulin production (O'Dowd et al., 1998; Matsumoto et al., 2000; Ku et al., 2012).

***De novo* variants in published datasets.** *De novo* variants observed in published NDD cohorts:

| **Chromosome** | **Position (hg38)** | **ref** | **alt** | **recurrence** | **cohort** | **annotation** |
| --- | --- | --- | --- | --- | --- | --- |
| 3 | 71754755 | G | C | 1 | DDD13k | missense |

**Clinical evidence.** No published clinical case reports or case series establishing an association between heterozygous *GPR27* sequence variants and NDD were identified. Several chromosomal deletions encompassing *GPR27* have been reported in individuals with developmental delay, intellectual disability, language impairment, and other neurological abnormalities. However, these deletions also encompass *FOXP1* and other genes, preventing attribution of the observed phenotypes specifically to *GPR27* (Bacon et al., 2012; Alotibi et al., 2024).

**Model organism evidence.** Experimental studies of *Gpr27*-deficient mice and zebrafish primarily demonstrate metabolic abnormalities. *Gpr27* knockout mice exhibit reduced body weight, decreased insulin gene expression, and mildly impaired glucose tolerance, without reported neurological abnormalities (Chopra et al., 2020). Similarly, *gpr27* knockout zebrafish exhibit altered acylcarnitine metabolism, impaired insulin-dependent Akt phosphorylation, and abnormal glucose homeostasis (Nath et al., 2020). An additional study reported increased skeletal muscle atrophy in aged *gpr27*-deficient zebrafish (Rutkove et al., 2023).

**Biological evidence.** *GPR27* is expressed in multiple brain regions, including areas involved in cognition and neuronal signaling (Matsumoto et al., 2000). Experimental studies suggest involvement in neuronal signaling pathways. Hossain et al. demonstrated that *GPR27* knockdown in neuronal-derived cells reduces plasmalogen-induced ERK phosphorylation, implicating *GPR27* in lipid-dependent signaling associated with neuronal survival (Hossain et al., 2016). Additionally, *Gpr27* expression is reduced in the cortex of *SHANK3*-overexpressing mice and is regulated by neuronal activity in cultured cortical neurons (Jin et al., 2018). *GPR27* activation has also been shown to increase intracellular lactate concentrations in astrocytes, suggesting a role in metabolic processes supporting neuronal function (Dolanc et al., 2022).

**Interpretation.** In the absence of sufficient clinical or relevant vertebrate model-organism evidence for a higher tier, the available biological evidence supports designation of *GPR27* as a **Tier 3 gene** for association with NDD.

#### *GPS2*

**Description**. *GPS2* encodes G-protein pathway suppressor 2, a transcriptional coregulator and component of the NCoR/SMRT-*HDAC3* corepressor complex. *GPS2* also acts as an inhibitor of non-proteolytic K63-linked ubiquitination mediated by the *Ubc13*/*UBE2N* E2 ubiquitin-conjugating enzyme. Through these functions, *GPS2* regulates transcriptional repression, inflammatory signaling, metabolic pathways, immune-cell development, and cellular stress responses.

**De novo variants in published datasets**. de novo variants observed in published NDD cohorts:

| **Chromosome** | **Position (hg38)** | **ref** | **alt** | **recurrence** | **cohort** | **annotation** |
| --- | --- | --- | --- | --- | --- | --- |
| 17 | 7311579 | T | A | 1 | GDX | missense |
| 17 | 7314319 | C | T | 1 | GDX | missense |
| 17 | 7314358 | G | A | 1 | RUMC2k | missense |
| 17 | 7314356 | G | T | 1 | UDN | missense |

**Clinical evidence**. Published reports describe individuals with developmental delay, intellectual disability, microcephaly, dysmorphic features, and, in one case, epilepsy in the context of chromosomal microdeletions encompassing *GPS2* and multiple additional genes (Krepischi-Santos et al., 2009; Komoike et al., 2010). These observations provide limited locus-level support but do not establish a *GPS2*-specific clinical association, because the reported variants are contiguous-gene deletions rather than isolated *GPS2* sequence variants.

**Model organism evidence**. Vertebrate model-organism evidence supports roles for *GPS2* in developmental and cellular processes. Endothelial-cell-specific *Gps2* knockout mice show embryonic lethality associated with defective vascularization and aberrant *TNFR1*-mediated endothelial cell death, supporting a role for *GPS2* in embryonic angiogenesis and endothelial survival (Lu et al., 2026). Additional mouse studies implicate *GPS2* in immune-cell development and metabolic regulation, including B-cell developmental defects and altered signaling pathway activation after *Gps2* perturbation (Lentucci et al., 2017; Drareni et al., 2020). These phenotypes support a developmental role for *GPS2*, although they do not directly model neurodevelopmental disease.

**Biological evidence**. *GPS2* is a core component of transcriptional regulatory machinery. As part of the NCoR/SMRT-*HDAC3* complex, *GPS2* contributes to transcriptional repression and enhancer/silencer regulation. *GPS2* also restricts *Ubc13*/*UBE2N*-mediated K63-linked ubiquitination, thereby modulating inflammatory and stress-responsive signaling pathways. These functions are biologically relevant to development and cellular homeostasis, but direct evidence linking *GPS2* disruption to a specific neurodevelopmental mechanism remains limited (Zhang et al., 2002; Lentucci et al., 2017; Gao et al., 2024).

**Interpretation**. *De novo* missense variants in *GPS2* were observed in NDD cohorts. Human evidence is limited to chromosomal microdeletions involving *GPS2* and multiple additional genes, and therefore does not establish a *GPS2*-specific clinical association. However, model-organism and biological evidence support roles for *GPS2* in embryonic angiogenesis, endothelial survival, immune-cell development, transcriptional regulation, and non-proteolytic ubiquitination. In the absence of sufficient gene-specific clinical or direct neurodevelopmental model evidence, the available biological evidence supports designation of *GPS2* as a **Tier 3 gene for association with NDD**.

## *H2AC6*

**Description**. *H2AC6*, also known as *HIST1H2AC*, encodes histone H2A type 1-C, a canonical H2A histone encoded within the chromosome 6 histone gene cluster.

**De novo variants in published datasets**. de novo variants observed in published NDD cohorts:

| **Chromosome** | **Position (hg38)** | **ref** | **alt** | **recurrence** | **cohort** | **annotation** |
| --- | --- | --- | --- | --- | --- | --- |
| 6 | 26124285 | G | C | 1 | DDD13k | missense |
| 6 | 26124435 | G | T | 1 | DDD13k | missense |
| 6 | 26124509 | G | A | 1 | DDD13k | missense |
| 6 | 26124435 | G | A | 1 | GDX | missense |
| 6 | 26124549 | G | A | 1 | GDX | missense |

**Clinical evidence**. A 2023 American Epilepsy Society abstract reported *H2AC6*-associated neurodevelopmental and epilepsy disorders. The study described 10 individuals with *H2AC6* variants and a shared neurodevelopmental spectrum characterized by developmental delay or intellectual disability, epilepsy, behavioral manifestations, and cerebellar atrophy. Less frequent features included nonspecific dysmorphism, abnormal head circumference, involuntary movements, cataract, and hearing loss. Most reported variants were located at or near predicted ligand-binding sites or interaction interfaces with other histone proteins or DNA. In silico modeling suggested functional effects for some variants, including altered interaction with other histone proteins or DNA. The authors concluded that *H2AC6* variants are associated with a neurodevelopmental epilepsy disorder and proposed this as a new disease entity (REF: AES 2023 abstract 3.359).

Additional patient-overlap evidence is available in DECIPHER; individuals with small sequence variants in *H2AC6*, including missense variants and small indels or multinucleotide substitutions with missense consequences, whose reported phenotypes overlap the neurodevelopmental and epilepsy spectrum described in the AES abstract. DECIPHER also lists CNV-overlap cases involving *H2AC6*. These CNV cases provide supportive database evidence, although they are less gene-specific than sequence-variant cases because copy-number variants may involve additional genes. *H2AC6* is also listed in Gene2Phenotype/GenCC as a limited autosomal dominant neurodevelopmental disorder association.

**Model organism evidence**. No model organism evidence was identified.

**Biological evidence**. The reported *H2AC6*-associated phenotype overlaps the broader spectrum of histone-related neurodevelopmental disorders. Germline variants in *H3-3A* and *H3-3B* cause Bryant-Li-Bhoj neurodevelopmental syndrome, characterized by developmental delay or intellectual disability, hypotonia, epilepsy, growth and head-size abnormalities, dysmorphic features, and abnormal neuroimaging. Recurrent *de novo* missense variants across multiple histone H4 genes cause a neurodevelopmental syndrome with intellectual disability and motor or gross developmental delay, with variable systemic features including growth abnormalities, microcephaly, and dysmorphism. Pathogenic variants in *H1-4*/*HIST1H1E* cause Rahman syndrome, an autosomal dominant neurodevelopmental disorder typically due to de novo variants and characterized by developmental delay or intellectual disability, hypotonia, and dysmorphic or overgrowth features. Although this phenotypic convergence does not establish an *H2AC6*-specific mechanism, it supports the broader biological plausibility that disruption of histone proteins or histone-regulatory machinery can produce neurodevelopmental phenotypes with epilepsy, behavioral manifestations, and structural brain abnormalities.

**Interpretation**. Multiple de novo missense variants in *H2AC6* were observed in NDD cohorts. A conference abstract reported 10 individuals with *H2AC6* variants and overlapping neurodevelopmental and epilepsy phenotypes, including developmental delay or intellectual disability, epilepsy, behavioral manifestations, and cerebellar atrophy. Additional DECIPHER patient-overlap evidence, including sequence variants and CNV-overlap cases involving *H2AC6*, supports phenotypic consistency, although the CNV evidence is interpreted cautiously because of possible involvement of neighboring genes. Together, the reported human phenotype, recurrence of missense variants in disease cohorts, database-level clinical evidence, and the biological role of *H2AC6* as a core histone support designation of *H2AC6* as a **Tier 1 gene for association with NDD**.

## *H2AX*

**Description.** *H2AX*, also known as *H2AFX*, encodes histone H2A.X, a replication-independent histone H2A variant involved in the DNA damage response and maintenance of genome stability. Following DNA double-strand breaks, *H2AX* is phosphorylated at serine 139 by *ATM* and related kinases, generating γH2AX and facilitating recruitment of DNA repair proteins to damaged chromatin (Burma et al., 2001; Celeste et al., 2002). *H2AX* also participates in the regulation of oxidative stress responses and neuronal mitochondrial homeostasis (Weyemi et al., 2018; Weyemi et al., 2019).

***De novo* variants in published datasets.** *De novo* variants observed in published NDD cohorts:

| **Chromosome** | **Position (hg38)** | **ref** | **alt** | **recurrence** | **cohort** | **annotation** |
| --- | --- | --- | --- | --- | --- | --- |
| 11 | 119095178 | C | A | 1 | DDD13k | missense |

**Clinical evidence.** No published clinical case reports or case series establishing an association between heterozygous *H2AX* variants and neurodevelopmental disorders were identified.

**Model organism evidence.** Mouse studies provide direct evidence for neurological consequences of *H2AX* deficiency. Weyemi et al. demonstrated impaired motor learning and coordination, reduced locomotor activity, and decreased rearing behavior in *H2AX* knockout mice. Treatment with the antioxidant N-acetylcysteine ameliorated behavioral abnormalities, implicating oxidative stress in the observed neurological phenotype. *H2AX* deficiency was associated with increased reactive oxygen species and impaired *NRF2*-dependent antioxidant responses, including reduced expression of antioxidant proteins in the striatum (Weyemi et al., 2018).

Additional experiments demonstrated that *H2AX* knockout mice exhibit increased neuronal vulnerability to mitochondrial dysfunction. Following treatment with the mitochondrial toxin 3-nitropropionic acid, knockout animals showed increased neuronal death in the striatum. *H2AX* deficiency also reduced mitochondrial respiratory complex protein levels and impaired mitochondrial homeostasis, providing a mechanistic explanation for the neurological abnormalities (Weyemi et al., 2019).

**Biological evidence.** *H2AX* is a central component of the DNA double-strand break response, facilitating recruitment of repair factors including *BRCA1*, 53BP1, and *NBS1* to damaged chromatin (Celeste et al., 2002). DNA repair and genome maintenance are particularly important for neuronal survival and development, as demonstrated by the neurological manifestations of disorders involving related pathways. Beyond DNA repair, *H2AX* regulates oxidative stress responses through *NRF2*-dependent transcription and supports mitochondrial biogenesis through PGC-1α. These functions provide a direct biological connection between *H2AX* disruption and impaired neuronal function (Weyemi et al., 2018; Weyemi et al., 2019).

**Interpretation.** Although no direct human clinical evidence establishing a heterozygous *H2AX*-associated neurodevelopmental disorder was identified, mouse knockout studies demonstrate neurological abnormalities, including impaired motor learning, motor coordination, and locomotor activity. Additional experiments implicate *H2AX* in neuronal mitochondrial homeostasis, protection against oxidative stress, and maintenance of genome integrity. In the absence of sufficient clinical evidence for Tier 1 designation, the directly relevant vertebrate neurological phenotypes support designation of *H2AX* as a **Tier 2 gene** for association with NDD.

#### *HDAC2*

**Description**. *HDAC2* encodes histone deacetylase 2, a class I histone deacetylase that removes acetyl groups from histone and non-histone proteins and functions as a transcriptional corepressor within multiprotein chromatin-regulatory complexes. *HDAC2* participates in chromatin remodeling, transcriptional regulation, cellular differentiation, DNA-damage responses, and neuronal gene regulation.

**De novo variants in published datasets**. *de novo* variants observed in published NDD cohorts:

| **Chromosome** | **Position (hg38)** | **ref** | **alt** | **recurrence** | **cohort** | **annotation** |
| --- | --- | --- | --- | --- | --- | --- |
| 6 | 113956675 | C | T | 1 | DDD13k | missense |
| 6 | 113956684 | C | G | 1 | DDD13k | missense |
| 6 | 113956068 | C | T | 1 | GDX | missense |
| 6 | 113956079 | T | G | 1 | GDX | missense |
| 6 | 113959979 | A | C | 1 | GDX | missense |

**Clinical evidence**. De novo *HDAC2* variants have been reported in individuals with syndromic neurodevelopmental phenotypes. Wagner et al. described an individual with a novel *de novo* *HDAC2* variant and clinical features consistent with Cornelia de Lange syndrome, including severe developmental delay, limb abnormalities, congenital heart defect, cryptorchidism and hypoplastic genitalia, growth retardation, and characteristic craniofacial features (Wagner et al., 2019).

Di Fede et al. subsequently reported an individual clinically diagnosed with Rubinstein-Taybi syndrome who was negative for variants in known Rubinstein-Taybi syndrome genes and carried a de novo frameshift variant in *HDAC2* (Di Fede et al., 2024). Functional analyses in patient-derived lymphoblastoid cell lines showed altered *HDAC2* nuclear localization, altered protein abundance, differences in acetylation patterns, and transcriptomic changes overlapping Rubinstein-Taybi syndrome cellular profiles. These results support *HDAC2* as a chromatinopathy gene and provide functional evidence for pathogenicity of the reported variant.

Additional conference-abstract evidence has reported de novo rare or protein-truncating *HDAC2* variants in developmental-disorder cohorts, including analyses focused on nonsense-mediated decay-escaping protein-truncating variants and aggregated developmental-disorder sequencing cohorts. Together, the published case reports and cohort-level observations support involvement of *HDAC2* disruption in syndromic neurodevelopmental disease.

**Model organism evidence**. Systematic mouse phenotyping from IMPC reports heterozygous neurological phenotypes for *Hdac2*, providing vertebrate model-organism support for the candidate association. *Hdac2* has established roles in brain development and neuronal function. Mouse studies have shown that a single allele of *Hdac2*, but not *Hdac1*, is sufficient for normal brain development in compound *Hdac1*/*Hdac2* mutant contexts, whereas loss of both *Hdac2* alleles with only one remaining *Hdac1* allele impairs brain development (Hagelkruys et al., 2014). Experimental neuronal studies further implicate *HDAC2* in regulation of synaptic plasticity, learning-related gene-expression programs, and neurodevelopmental chromatin regulation. Together, the IMPC heterozygous neurological phenotype and experimental mouse data support a role for *HDAC2* dosage and function in nervous-system development.

**Biological evidence**. *HDAC2* is a core chromatin-regulatory enzyme that participates in transcriptional repression through histone deacetylation. Class I HDACs, including *HDAC1*, *HDAC2*, *HDAC3*, and *HDAC8*, function in multiprotein complexes such as *Sin3*, NuRD, CoREST, and related regulatory complexes. Pathogenic variants in other HDAC genes, including *HDAC4*, *HDAC6*, and *HDAC8*, cause neurodevelopmental or syndromic developmental disorders, placing *HDAC2* within an established chromatin-regulatory disease pathway. The functional data from the reported *HDAC2* frameshift case, together with the known role of *HDAC2* in chromatin regulation and neuronal gene-expression programs, provide biological plausibility for the candidate association*.*

**Interpretation**. Multiple *de novo* missense variants in *HDAC2* were observed in NDD cohorts. Published human reports describe *de novo HDAC2* variants in individuals with syndromic neurodevelopmental phenotypes resembling known chromatinopathies, including Cornelia de Lange-like and Rubinstein-Taybi-like presentations. Functional studies in patient-derived cells support altered *HDAC2* localization, acetylation, and transcriptional regulation for at least one reported de novo frameshift variant. Together with other lines of evidence listed above, these findings support designation of *HDAC2* as a **Tier 1 gene for association with NDD**.

As *HDAC2* was reported as one of the genes associated with NDD at FDR 5% by Hamanaka et al. (2022), **we included a flag for prior statistical evidence**.

## *IK*

**Description.** *IK*, also known as *RED*, encodes a nuclear protein involved in pre-mRNA splicing, cell-cycle regulation, and genome maintenance. *IK* forms a complex with *SMU1* and participates in spliceosome activation, particularly facilitating the efficient splicing of short introns. *IK* also regulates mitotic progression and DNA damage responses through effects on *ATM* pre-mRNA processing (Keiper et al., 2019; Ka et al., 2020).

***De novo* variants in published datasets.** *De novo* variants observed in published NDD cohorts:

| **Chromosome** | **Position (hg38)** | **ref** | **alt** | **recurrence** | **cohort** | **annotation** |
| --- | --- | --- | --- | --- | --- | --- |
| 5 | 140654008 | C | T | 1 | DDD13k | missense |
| 5 | 140654012 | C | G | 1 | GDX | missense |
| 5 | 140654053 | G | A | 1 | GDX | loss-of-function |
| 5 | 140654011 | A | G | 1 | RUMC2k | missense |
| 5 | 140657591 | G | A | 1 | RUMC2k | missense |

**Clinical evidence.** No published clinical case reports or case series establishing an association between heterozygous *IK* variants and neurodevelopmental disorders were identified.

**Model organism evidence.** Vertebrate model-organism studies demonstrate an essential role for *IK* in development. Ka et al. (2021) generated *ik* knockout zebrafish and observed severe embryonic abnormalities, including impaired swimming, abnormal skeletal muscle development, defective neuromuscular junction formation, and embryonic lethality. Loss of *ik* disrupted splicing of muscle differentiation genes and reduced expression of the myogenic regulator *myod1*.

Systematic IMPC phenotyping reports increased grip strength, abnormal corneal morphology, and reproductive abnormalities in heterozygous *Ik* knockout mice, whereas homozygous mutants exhibit early lethality. These findings provide additional vertebrate developmental evidence, although the neurological relevance of the increased grip-strength phenotype remains uncertain.

**Biological evidence.** *IK* is an auxiliary component of the spliceosome that interacts with *SMU1* and facilitates the transition of spliceosomal B complexes to catalytically active complexes. Experimental depletion of *IK* disrupts pre-mRNA splicing, particularly for short introns (Keiper et al., 2019). *IK* also regulates *ATM* expression through pre-mRNA splicing, thereby contributing to DNA damage responses and genome stability (Ka et al., 2020). Defects in spliceosomal proteins are established causes of neurodevelopmental disorders. For example, biallelic variants in *FRA10AC1*, another spliceosome-associated protein, cause a syndromic disorder involving intellectual disability, developmental delay, and brain abnormalities (von Elsner et al., 2022). Together, these observations provide biological plausibility for an NDD association.

**Interpretation.** *De novo* missense and loss-of-function variants in *IK* were observed in NDD cohorts. Although no direct human clinical evidence was identified, vertebrate studies demonstrate essential roles for *IK* in embryonic development and neuromuscular function. In particular, *ik* knockout zebrafish exhibit severe developmental abnormalities, impaired swimming, and defective neuromuscular junction formation, supporting a role for *IK* in neuromuscular development. The established involvement of *IK* in pre-mRNA splicing, cell-cycle regulation, and DNA damage responses provides additional biological plausibility for an NDD association. In the absence of sufficient clinical evidence for Tier 1 designation, the vertebrate developmental and neuromuscular phenotypes support designation of *IK* as a **Tier 2 gene** for association with NDD.

#### *ING3*

**Description.** *ING3* encodes inhibitor of growth protein 3, a chromatin-associated protein and core component of the NuA4/*TIP60* histone acetyltransferase complex. *ING3* recognizes histone H3K4me3 through its plant homeodomain (PHD) and facilitates acetylation of histones H2A and H4, regulating transcription, cell proliferation, apoptosis, and DNA repair. *ING3* is required for normal embryonic development, including neural tube closure and early brain formation (Doyon et al., 2004; Kim et al., 2016; Fink et al., 2019).

***De novo* variants in published datasets.** *De novo* variants observed in published NDD cohorts:

| **Chromosome** | **Position (hg38)** | **ref** | **alt** | **recurrence** | **cohort** | **annotation** |
| --- | --- | --- | --- | --- | --- | --- |
| 7 | 120974789 | G | A | 1 | GDX | loss-of-function |
| 7 | 120951185 | A | C | 1 | RUMC2k | missense |

**Clinical evidence.** Torene et al. identified two individuals with de novo *ING3* protein-truncating variants predicted to escape nonsense-mediated decay in an analysis of 29,031 neurodevelopmental disorder trios. Both individuals had NDD with multiple congenital anomalies, and the gene showed nominal enrichment for these variants (P = 1.98 × 10⁻⁵). However, detailed individual-level phenotypes were not presented, and the evidence was not considered sufficient to establish a definitive *ING3*-associated developmental disorder (Torene et al., 2024). Because this study used GeneDx data, the statistical evidence may not be independent of the present analysis. No additional published clinical case series establishing a heterozygous *ING3*-associated NDD was identified.

**Model organism evidence.** Mouse studies provide strong evidence for a role for *ING3* in early neural development. Fink et al. generated mice carrying an insertional disruption of *Ing3* and demonstrated that homozygous mutants exhibit severe growth retardation and embryonic lethality around E10.5–E11.5. Microcomputed tomography revealed abnormal neural tube closure and failure to form closed primary brain vesicles, including defects in the developing forebrain, midbrain, and hindbrain. *ING3* was strongly expressed in the developing brains of wild-type and heterozygous embryos, whereas expression was absent in homozygous mutants. Reintroduction of *ING3* rescued the embryonic lethal phenotype, supporting a causal role for *Ing3* disruption (Fink et al., 2019). These findings were subsequently confirmed in additional experiments (Lang et al., 2025). Heterozygous mice developed normally, and no specific postnatal neurological or behavioral phenotype was reported.

**Biological evidence.** *ING3* is a component of the NuA4/*TIP60* histone acetyltransferase complex, which regulates developmental gene expression through histone acetylation and chromatin remodeling. Its PHD domain recognizes H3K4me3, facilitating recruitment of chromatin-regulatory machinery to transcriptionally active regions (Doyon et al., 2004; Kim et al., 2016). *ING3* also participates in DNA damage responses and is required for *ATM* activation and efficient repair of DNA double-strand breaks through homologous recombination and nonhomologous end joining (Mouche et al., 2019). These functions, together with the established involvement of chromatin-regulatory complexes in neurodevelopmental disorders, provide biological plausibility for an NDD association.

**Interpretation.** Mouse knockout experiments demonstrate severe defects in neural tube closure and primary brain vesicle formation, providing direct evidence for an essential role in early brain development. These findings, together with the role of *ING3* in chromatin regulation and DNA repair, support designation of *ING3* as a **Tier 2 gene** for association with NDD.

#### *KBTBD7*

**Description**. *KBTBD7* encodes a Kelch-repeat and BTB-domain-containing protein that functions as a substrate adaptor for *CUL3*-based E3 ubiquitin ligase complexes. *KBTBD7*, together with the closely related adaptor *KBTBD6*, regulates ubiquitin-dependent degradation of specific substrates, including proteins involved in cytoskeletal signaling, planar cell polarity, dopamine signaling, inflammatory responses, and cellular stress pathways.

**De novo variants in published datasets**. *de novo* variants observed in published NDD cohorts:

| **Chromosome** | **Position (hg38)** | **ref** | **alt** | **recurrence** | **cohort** | **annotation** |
| --- | --- | --- | --- | --- | --- | --- |
| 13 | 41192703 | A | G | 1 | DDD13k | missense |
| 13 | 41192703 | A | G | 1 | GDX | missense |
| 13 | 41193116 | G | A | 1 | GDX | missense |
| 13 | 41192703 | A | G | 1 | RUMC2k | missense |

**Clinical evidence**. None identified. However, *KBTBD7* has prior statistical evidence as a candidate NDD gene. In a large-scale analysis integrating de novo SNVs and CNVs in neurodevelopmental disorders, *KBTBD7* was included among plausible candidate genes with recurrent *de novo* missense variants affecting the same amino acid. The recurrence of *de novo* missense variants at the same position was interpreted as supporting pathogenicity of the specific variants and association of the gene with NDD (Hamanaka et al., 2022). Note that this evidence is non-independent with our analyses since it is obtained using some of the same datasets.

**Model organism evidence**. Vertebrate model-organism evidence supports a developmental role for *KBTBD7*. In zebrafish, *KBTBD7* regulates Wnt/planar cell polarity signaling through p97/*VCP*-*KBTBD7*-mediated ubiquitination and endoplasmic reticulum-associated degradation of Vangl proteins. *KBTBD7* perturbation altered *Vangl2* abundance and caused convergent-extension defects during zebrafish gastrulation, a canonical developmental phenotype associated with disrupted Wnt/PCP signaling (Feng et al., 2021). In addition, IMPC reports statistically significant abnormalities of behavior and skeleton .

**Biological evidence**. *KBTBD7* functions as a substrate adaptor in *CUL3*-RING E3 ubiquitin ligase complexes. *KBTBD6*/*KBTBD7* complexes cooperate with GABARAP-family proteins to regulate *TIAM1* ubiquitination and *RAC1* signaling, linking *KBTBD7* to cytoskeletal organization, cell migration, and cell polarity (Genau et al., 2015). *KBTBD7* also regulates Vangl protein stability and Wnt/PCP signaling, a pathway involved in vertebrate gastrulation and tissue morphogenesis (Feng et al., 2021).

**Interpretation**. Recurrent *de novo* missense variants in *KBTBD7* were observed in NDD cohorts, including recurrence of the same variant across independent datasets. Prior statistical evidence from a large NDD de novo variant analysis supports *KBTBD7* as a plausible candidate NDD gene. No direct human clinical case series was identified, but vertebrate model evidence implicates *KBTBD7* in Wnt/PCP-dependent convergent extension during zebrafish gastrulation, and biological studies support roles in *CUL3*-mediated ubiquitination, *TIAM1*/*RAC1* signaling, Vangl regulation, and developmental cell-polarity pathways. In the absence of sufficient clinical evidence for Tier 1 designation, the prior statistical evidence, vertebrate developmental model evidence, and supporting biological data support designation of *KBTBD7* as a **Tier 2 gene for association with ND**D.

*KBTBD7* was reported as one of the genes associated with NDD at FDR 5% by Hamanaka et al. (2022), and therefore we included a **flag for prior statistical evidence**.

#### *LATS1*

**Description.** *LATS1* encodes large tumor suppressor kinase 1, a serine/threonine kinase and core component of the Hippo signaling pathway. Together with *LATS2*, *LATS1* phosphorylates and inhibits the transcriptional coactivators *YAP* and *TAZ*, regulating cell proliferation, differentiation, apoptosis, and tissue growth. The *LATS1*/2–*YAP*/*TAZ* pathway is particularly important for neural progenitor proliferation and normal brain development (Lavado et al., 2018; Martínez Traverso et al., 2022).

***De novo* variants in published datasets.** *De novo* variants observed in published NDD cohorts:

| **Chromosome** | **Position (hg38)** | **ref** | **alt** | **recurrence** | **cohort** | **annotation** |
| --- | --- | --- | --- | --- | --- | --- |
| 6 | 149701931 | T | C | 1 | DDD13k | missense |
| 6 | 149680039 | G | A | 1 | GDX | missense |
| 6 | 149683621 | T | C | 1 | GDX | missense |
| 6 | 149701929 | T | G | 1 | GDX | missense |

**Clinical evidence.** No published clinical case series establishing an association between heterozygous *LATS1* variants and neurodevelopmental disorders was identified. Geng et al. reported a heterozygous *LATS1* missense variant, p.Thr274Ile, segregating with familial cerebral cavernous malformations in a five-generation Chinese family. Functional experiments suggested altered endothelial angiogenesis associated with the variant. However, no specific neurodevelopmental phenotype was established, and this finding provides limited evidence for a vascular rather than a neurodevelopmental association (Geng et al., 2022).

**Model organism evidence.** Systematic IMPC phenotyping reports significantly decreased locomotor activity and impaired prepulse inhibition in homozygous *Lats1* knockout mice, as well as decreased grip strength in heterozygous animals. These findings provide direct *Lats1*-specific evidence for neurological and motor abnormalities.

Additional mouse studies demonstrate essential roles for *LATS1*/2 signaling during brain development. Conditional deletion of both *Lats1* and *Lats2* in neural progenitor cells causes transient expansion of radial glial progenitors followed by extensive apoptosis, impaired neuronal differentiation, and severe cortical dysplasia. These abnormalities result from excessive *YAP*/*TAZ* activation, increased transcriptional activity, and replication stress. Importantly, single-gene knockouts and mice retaining one functional Lats allele developed normally in this model, indicating functional redundancy between *LATS1* and *LATS2* (Lavado et al., 2018).

Similarly, conditional deletion of *Lats1* and *Lats2* in the developing cranial neuroepithelium causes microcephaly, defective neural tube closure, and craniofacial abnormalities. These phenotypes are associated with disrupted neuroepithelial organization and abnormal TGFβ-dependent epithelial-to-mesenchymal transition, and can be rescued by deletion of *Yap* and *Taz* (Martínez Traverso et al., 2022).

**Biological evidence.** *LATS1* is a core regulator of Hippo signaling, which controls tissue growth and cell differentiation through phosphorylation-dependent inhibition of *YAP*/*TAZ* transcriptional activity. Experimental studies demonstrate that this pathway regulates neural progenitor proliferation, neuronal differentiation, and maintenance of neuroepithelial architecture. Loss of *LATS1*/2 activity causes *YAP*/*TAZ*-dependent hypertranscription, DNA replication stress, and apoptosis in developing neural tissue (Lavado et al., 2018). These functions provide direct biological plausibility for involvement of *LATS1* in neurodevelopmental disorders.

**Interpretation.** Systematic mouse phenotyping demonstrates neurological and behavioral abnormalities, including impaired prepulse inhibition and decreased locomotor activity. Additional vertebrate experiments establish essential roles for *LATS1*/2 signaling in neural progenitor regulation, cortical development, and neural tube formation. Although the severe developmental abnormalities were observed following combined *Lats1*/*Lats2* deletion, the *Lats1*-specific neurological phenotypes provide independent support for the candidate association. In the absence of sufficient clinical evidence for Tier 1 designation, the vertebrate neurological and neurodevelopmental phenotypes support designation of *LATS1* as a **Tier 2 gene** for association with NDD.

#### *MAEA*

**Description**. *MAEA* encodes macrophage erythroblast attacher, a RING-domain-containing core component of the CTLH E3 ubiquitin ligase complex. *MAEA* contributes to ubiquitin-dependent regulation of DNA repair, replication-stress responses, autophagy, hematopoietic stem-cell maintenance, and developmental signaling pathways. *MAEA* is an important regulator of homologous recombination, *RAD51* loading, and replication fork stability.

**De novo variants in published datasets**. *de novo* variants observed in published NDD cohorts:

| **Chromosome** | **Position (hg38)** | **ref** | **alt** | **recurrence** | **cohort** | **annotation** |
| --- | --- | --- | --- | --- | --- | --- |
| 4 | 1312009 | C | T | 1 | DDD13k | missense |
| 4 | 1339159 | A | G | 1 | DDD13k | missense |
| 4 | 1339165 | T | G | 1 | DDD13k | missense |
| 4 | 1289947 | A | G | 1 | GDX | missense |
| 4 | 1315453 | C | G | 1 | GDX | missense |
| 4 | 1322442 | G | A | 1 | GDX | missense |
| 4 | 1327676 | G | A | 1 | GDX | missense |
| 4 | 1315552 | C | A | 1 | UDN | loss-of-function |

**Clinical evidence**. Zeinali et al. identified disease-associated *MAEA* variants in individuals with developmental abnormalities including microcephaly, craniofacial abnormalities, ocular defects, and heart malformations. Four disease-linked missense variants, R34C, E349G, Y394D, and M396R, were shown to impair replication-stress responses, supporting pathogenic effects on *MAEA*-dependent genome-maintenance pathways (Zeinali et al., 2025).

The DECIPHER DDD research variant-overlap page for *MAEA* lists additional individuals with *MAEA* variants and developmental phenotypes overlapping the published DIADEM spectrum. Reported DECIPHER phenotypes included developmental delay or intellectual disability, delayed speech or language development, abnormal tone or hypotonia, motor delay, dysmorphic features, and additional variable congenital or neurological features.

**Model organism evidence**. Loss of *MAEA* impairs homologous recombination-dependent DNA repair, replication fork progression, fork protection, and replication fork restart. Patient-associated *MAEA* variants similarly compromise DNA repair and replication-stress responses in cellular models and patient-derived cells (Zeinali et al., 2025; Hough et al., 2026). *Xenopus* and other developmental model systems further support roles for *MAEA*/CTLH-complex activity in early developmental processes and genome-integrity pathways.

**Biological evidence**. *MAEA* functions as the catalytic E3 ubiquitin ligase subunit of the CTLH complex with multiple critical roles (Zeinali et al., 2025; Wei et al., 2021; Goto et al., 2023; Wang et al., 2025; Hough et al., 2026).

**Interpretation**. *De novo* missense and loss-of-function variants in *MAEA* were observed in NDD cohorts. Published human evidence identifies *MAEA* variants in individuals with developmental abnormalities, including microcephaly, craniofacial, ocular and cardiac defects. Additional DECIPHER patient-overlap evidence shows phenotypic consistency with this spectrum. Functional studies show that patient-associated variants impair *MAEA*-dependent DNA repair and replication-stress responses, providing a mechanistic link between *MAEA* disruption and developmental disease. Therefore, we designated *MAEA* as a **Tier 1 gene for association with NDD**.

#### *MAP3K12*

**Description.** *MAP3K12* encodes dual leucine zipper kinase (*DLK*), a serine/threonine kinase that activates the JNK/c-Jun signaling pathway. *MAP3K12* regulates neuronal migration, axon formation, developmental neuronal apoptosis, and responses to axonal injury. It is particularly important for the establishment of axonal projections and normal cortical development (Hirai et al., 2006; Itoh et al., 2011).

***De novo* variants in published datasets.** *De novo* variants observed in published NDD cohorts:

| **Chromosome** | **Position (hg38)** | **ref** | **alt** | **recurrence** | **cohort** | **annotation** |
| --- | --- | --- | --- | --- | --- | --- |
| 12 | 53482173 | G | A | 1 | DDD13k | missense |
| 12 | 53483061 | C | T | 1 | DDD13k | missense |
| 12 | 53483430 | C | T | 1 | DDD13k | missense |
| 12 | 53482573 | G | A | 1 | GDX | loss-of-function |
| 12 | 53482615 | G | A | 1 | GDX | missense |
| 12 | 53483431 | G | A | 1 | GDX | missense |
| 12 | 53486533 | C | T | 1 | GDX | missense |
| 12 | 53487106 | C | T | 1 | GDX | missense |
| 12 | 53482840 | C | T | 1 | RUMC2k | missense |

**Clinical evidence.** Limited human genetic evidence supports a possible association between *MAP3K12* and neurodevelopmental disorders. Li et al. reported a de novo *MAP3K12* missense variant, c.436G>A, in an individual with an unspecified neurodevelopmental disorder. Functional analysis using a minigene assay demonstrated abnormal splicing resulting in a 91-bp deletion within exon 4 (Li et al., 2024a). Additionally, an ASHG 2017 conference abstract reported a rare loss-of-function *MAP3K12* variant in an individual with cerebral palsy identified through the Geisinger/Regeneron DiscovEHR cohort. However, detailed phenotypic information and segregation evidence were not provided.

**Model organism evidence.** Strong vertebrate model-organism evidence supports a role for *MAP3K12* in brain development. Hirai et al. demonstrated that homozygous *Map3k12* knockout mice exhibit severe defects in cortical neuronal migration and axon formation, including reduced corpus callosum size, abnormal anterior commissure morphology, reduced internal capsule projections, and disrupted cortical neuronal organization. The mutants also exhibited reduced JNK signaling and perinatal lethality (Hirai et al., 2006).

Additional mouse experiments demonstrated that *MAP3K12* regulates developmental neuronal apoptosis. *Map3k12*-deficient mice exhibited approximately twice the normal number of spinal motor neurons due to reduced programmed neuronal death during development (Itoh et al., 2011). Together, these findings provide direct evidence for essential roles in neuronal migration, axonal connectivity, and nervous-system development.

**Biological evidence.** *MAP3K12* activates the JNK/c-Jun signaling cascade and regulates neuronal cytoskeletal organization, axon growth, and neuronal survival. Experimental depletion of *MAP3K12* alters expression of axon guidance genes, including *NRP1*, *PLXNA4*, *EPHA7*, and *SEMA6B*, providing a mechanistic connection to neuronal development (Blondeau et al., 2016). *MAP3K12* also regulates neuronal stress responses and axonal regeneration following injury. More recently, heterozygous and de novo variants in *MAP2K4*, a downstream kinase in the JNK signaling pathway, were associated with a neurodevelopmental syndrome characterized by developmental delay, intellectual disability, and epilepsy, providing additional pathway-level support (Nomakuchi et al., 2026).

**Interpretation.** Limited human evidence includes a de novo splice-altering variant in an individual with NDD and a rare loss-of-function variant reported in cerebral palsy. However, vertebrate model-organism studies provide strong and direct evidence for neurodevelopmental functions, including cortical neuronal migration, axon tract formation, and developmental neuronal apoptosis. These findings, together with the established involvement of *MAP3K12* in neuronal JNK signaling and axon guidance, support designation of *MAP3K12* as a **Tier 2 gene** for association with NDD.

#### *MAZ*

**Description.** *MAZ* encodes *MYC*-associated zinc finger protein, a transcription factor located within the recurrent 16p11.2 copy-number variation region associated with autism and neurodevelopmental disorders. *MAZ* regulates transcriptional initiation, chromatin organization, and developmental gene expression, including processes involved in gliogenesis and neuronal differentiation (Liu et al., 2016; Ortabozkoyun et al., 2022).

**Clinical evidence.** *MAZ* is located within the recurrent 16p11.2 deletion region associated with developmental delay, intellectual disability, autism, and additional congenital abnormalities. However, these deletions encompass multiple genes and do not establish *MAZ*-specific causality.

Seese et al. reported an individual with developmental delay, bilateral microphthalmia, and coloboma carrying a heterozygous *MAZ* splice-donor variant, c.1107+1G>A, predicted to cause loss of function. The variant was absent from the unaffected mother and sibling, but paternal testing was unavailable. Additional individuals with developmental delay or Asperger syndrome carried multigene 16p11.2 deletions encompassing *MAZ* (Seese et al., 2026). Previous studies also implicated *MAZ* in congenital genitourinary and ocular malformations (Haller et al., 2018; Medina-Martinez et al., 2020). These observations provide limited human support for developmental disease but do not establish a specific heterozygous *MAZ*-associated NDD.

**Model organism evidence.** Mouse studies provide direct evidence for neurological consequences of *MAZ* disruption. Systematic IMPC phenotyping reports decreased exploration in a novel environment and abnormal auditory brainstem responses in heterozygous *Maz* knockout mice. Additional neuroanatomical phenotypes include reduced corpus callosum, internal capsule, cingulate cortex, and habenula sizes, alongside altered somatosensory cortex and ventricular morphology.

Kretz et al. independently investigated heterozygous knockouts of individual genes within the autism-associated 16p11.2 region and identified *Maz* among genes associated with altered brain anatomy in male mice, affecting multiple neuroanatomical categories. These associations were nominally significant but did not survive stringent multiple-testing correction (Kretz et al., 2023).

Additional mouse studies demonstrated dosage-sensitive developmental abnormalities, including perinatal lethality, genitourinary malformations, and ocular developmental defects. Heterozygous *Maz* deficiency causes bladder abnormalities, while loss of *Maz* disrupts Wnt-dependent eye development (Haller et al., 2018; Medina-Martinez et al., 2020).

**Biological evidence.** *MAZ* regulates developmental gene expression and chromatin organization through interactions with *CTCF* and cohesin. Experimental disruption of *MAZ* alters Hox gene expression and chromatin insulation during differentiation of embryonic stem cells into motor neurons (Ortabozkoyun et al., 2022). *MAZ* also regulates *ADAM10* transcription and *NOTCH1* signaling in neural progenitor cells, facilitating gliogenesis in response to cardiotrophin-1 (Liu et al., 2016).

More recently, Brudno et al. demonstrated that *MAZ* represses transcription of linker histones H1.2 and H1.5. *MAZ* knockdown increases their expression, producing transcriptional changes involving synaptic signaling, chromatin organization, and neural differentiation. These findings provide a potential mechanism connecting reduced *MAZ* dosage within the 16p11.2 deletion to autism-associated transcriptional abnormalities (Brudno et al., 2026).

**Interpretation.** Vertebrate model-organism studies demonstrate neurological and neuroanatomical abnormalities following *Maz* disruption, including altered exploratory behavior and abnormalities of cortical and commissural structures. Experimental evidence additionally implicates *MAZ* in gliogenesis, chromatin organization, and transcriptional regulation of neurodevelopmentally relevant genes. In the absence of sufficient clinical evidence for Tier 1 designation, the directly relevant vertebrate neurological phenotypes support designation of *MAZ* as a **Tier 2 gene** for association with NDD.

#### *MIDEAS*

**Description**. *MIDEAS* encodes mitotic deacetylase-associated SANT domain protein, a core scaffolding component of the MiDAC histone deacetylase complex. The MiDAC complex contains *MIDEAS*, *DNTTIP1*, and *HDAC1*/2 and regulates gene expression through histone deacetylation.

***De novo* variants in published datasets**. *de novo* variants observed in published NDD cohorts:

| **Chromosome** | **Position (hg38)** | **reference** | **alternative** | **recurrence** | **cohort** | **annotation** |
| --- | --- | --- | --- | --- | --- | --- |
| 14 | 73729774 | T | C | 1 | DDD13k | missense |
| 14 | 73729802 | A | C | 1 | DDD13k | missense |
| 14 | 73726875 | G | C | 1 | GDX | missense |
| 14 | 73729768 | G | A | 2 | GDX | missense |
| 14 | 73738733 | G | A | 1 | GDX | missense |

**Clinical evidence**. Fairall et al. (2025) reported two unrelated individuals carrying the same de novo heterozygous missense variant, *MIDEAS* p.Tyr654Ser. Both individuals presented with a multisystem disorder characterized by delayed speech development, joint contractures, dysmorphic features, and gastrointestinal dysmotility.

**Model organism evidence**. Mouse model evidence supports an essential developmental role for the MiDAC complex and *MIDEAS*. Mice lacking *Mideas* die during late embryogenesis and show severe developmental abnormalities, including heart malformations and hematopoietic failure. Similar phenotypes are observed after loss of *Dnttip1*, another core MiDAC component, supporting the developmental importance of the intact MiDAC complex (Turnbull et al., 2020).

**Biological evidence**. *MIDEAS* functions as a core scaffold of the MiDAC histone deacetylase complex. Structural and biochemical studies show that *MIDEAS* interacts with *HDAC1*/2 (*HDAC2* is another identified candidate) and *DNTTIP1* to form a functional deacetylase complex (Turnbull et al., 2020; Itoh et al., 2015; Alshehri et al., 2025).

**Interpretation**. Multiple *de novo* missense variants in *MIDEAS* were observed in NDD cohorts. Published human evidence identifies the same de novo *MIDEAS* p.Tyr654Ser variant in two unrelated individuals with a multisystem neurodevelopmental syndrome characterized by delayed speech development, joint contractures, dysmorphic features, and gastrointestinal dysmotility. Functional studies support a gain-of-function mechanism involving increased MiDAC deacetylase activity. Mouse knockout studies show that *MIDEAS* is essential for embryonic development, and MiDAC regulates neurodevelopmental gene-expression programs involved in neurite outgrowth. DECIPHER cases included in our study show phenotypic similarity to the published *MIDEAS*-associated syndrome, including developmental or speech delay together with multisystem features such as joint contractures and/or gastrointestinal involvement. Therefore, we designated *MIDEAS* as a **Tier 1 gene for association with NDD.**

#### *MSI1*

**Description.** *MSI1* encodes Musashi RNA-binding protein 1, a conserved post-transcriptional regulator expressed predominantly in neural stem and progenitor cells. *MSI1* regulates translation of target mRNAs involved in neural stem-cell maintenance, proliferation, differentiation, and neuronal development. Through translational repression of *NUMB*, *MSI1* promotes Notch signaling, while additional targets include proteins involved in cell-cycle regulation, neuronal migration, and brain development (Imai et al., 2001; Sakakibara et al., 2002; Kuwako et al., 2010).

***De novo* variants in published datasets.** *De novo* variants observed in published NDD cohorts:

| **Chromosome** | **Position (hg38)** | **ref** | **alt** | **recurrence** | **cohort** | **annotation** |
| --- | --- | --- | --- | --- | --- | --- |
| 12 | 120359014 | G | A | 1 | DDD13k | missense |
| 12 | 120346202 | G | A | 1 | GDX | missense |
| 12 | 120357863 | C | T | 1 | GDX | missense |
| 12 | 120363099 | G | GC | 1 | GDX | loss-of-function |
| 12 | 120363104 | C | G | 1 | GDX | missense |

**Clinical evidence.** Chavali et al. identified two siblings from a consanguineous family with autosomal recessive primary microcephaly carrying a homozygous *MSI1* missense variant, p.Ala184Val. Functional experiments demonstrated that the variant impaired *MSI1* RNA binding, reduced *MCPH1* protein expression, and caused premature chromosome condensation in patient-derived cells. However, the siblings also carried homozygous variants in three additional genes, preventing definitive attribution of the phenotype to *MSI1* alone (Chavali et al., 2017). Gene2Phenotype subsequently listed *MSI1*-related microcephaly as a limited-confidence biallelic association.

Additional clinical evidence comes from a patient with global developmental delay, intellectual disability, refractory epilepsy, spasticity, and congenital heart defects carrying a de novo 6.6-Mb deletion encompassing *MSI1* and approximately 121 additional genes. This observation provides locus-level support but does not establish an *MSI1*-specific association (Bazeeb et al., 2025). No published clinical series establishing a dominant neurodevelopmental disorder caused by heterozygous *MSI1* sequence variants was identified.

**Model organism evidence.** Strong vertebrate model-organism evidence supports a role for *MSI1* in nervous-system development. Sakakibara et al. demonstrated that homozygous *Msi1* knockout mice develop hydrocephalus, abnormalities of the ventricular ependyma, corpus callosum defects, and impaired differentiation of neural stem cells. Affected animals also exhibit neurological abnormalities and reduced postnatal survival (Sakakibara et al., 2002).

Kuwako et al. subsequently demonstrated that *Msi1*-deficient mice exhibit severely impaired neuronal migration and axonal midline crossing of precerebellar neurons. Mechanistically, *MSI1* regulates translation of the axon guidance receptor *ROBO3*, and its deficiency substantially reduces *ROBO3* protein expression without affecting mRNA abundance (Kuwako et al., 2010). Additional zebrafish experiments demonstrated that morpholino-mediated depletion of *msi1* causes abnormal central nervous system development (Shibata et al., 2012).

**Biological evidence.** *MSI1* is a post-transcriptional regulator of neural development that controls the translation of multiple mRNAs involved in cell fate determination and neuronal differentiation. Its repression of *NUMB* promotes Notch signaling and maintenance of neural progenitor populations (Imai et al., 2001). *MSI1* also regulates oligodendrocyte progenitor differentiation and survival, supporting roles in gliogenesis and CNS maintenance (Dobson et al., 2008). Chavali et al. demonstrated that *MSI1* directly regulates translation of *MCPH1*, a gene implicated in primary microcephaly, providing an additional mechanistic connection between *MSI1* function and human brain development (Chavali et al., 2017).

**Interpretation.** Vertebrate model-organism studies provide strong and direct evidence for neurological involvement, including hydrocephalus, corpus callosum abnormalities, impaired neuronal migration, and defective axonal midline crossing. These findings, together with the established role of *MSI1* in neural progenitor regulation and neurodevelopmental signaling, support designation of *MSI1* as a **Tier 2 gene** for association with NDD.

#### *NCL*

**Description.** *NCL* encodes nucleolin, an abundant multifunctional nucleolar RNA-binding protein involved in ribosomal RNA transcription, ribosome biogenesis, chromatin regulation, and RNA metabolism. Nucleolin also participates in neuronal growth by regulating the axonal transport and localization of mRNAs through interactions with kinesin motor proteins (Perry et al., 2016; Doron-Mandel et al., 2021).

***De novo* variants in published datasets.** *De novo* variants observed in published NDD cohorts:

| **Chromosome** | **Position (hg38)** | **ref** | **alt** | **recurrence** | **cohort** | **annotation** |
| --- | --- | --- | --- | --- | --- | --- |
| 2 | 231456631 | G | A | 1 | DDD13k | loss-of-function |
| 2 | 231457721 | G | A | 1 | DDD13k | loss-of-function |
| 2 | 231456120 | CAG | C | 1 | GDX | loss-of-function |
| 2 | 231457729 | ATC | A | 1 | GDX | loss-of-function |

**Clinical evidence.** Sheikh et al. reported a *de novo NCL* frameshift variant, p.Gly664Glufs*70, in an individual with autism spectrum disorder. Functional experiments demonstrated that the variant altered nucleolin localization from the nucleolus to the nucleoplasm and disrupted its intracellular mobility. The variant affects the C-terminal glycine/arginine-rich domain and is not predicted to trigger nonsense-mediated decay, suggesting a mechanism involving altered protein function or localization rather than straightforward haploinsufficiency (Sheikh et al., 2021).

More recently, Tan et al. identified *NCL* among candidate autism risk genes through analysis of *de novo* variation in Chinese ASD families and larger combined ASD datasets, providing additional statistical support, although a characteristic clinical phenotype remains undefined (Tan et al., 2026).

**Model organism evidence.** Vertebrate studies support roles for *NCL* in neuronal growth and embryonic development. Doron-Mandel et al. generated mice carrying a deletion of the nucleolin glycine/arginine-rich domain. Heterozygous mutants showed reduced axonal localization of nucleolin and its cargo mRNAs, including *Kpnb1* and mTOR, together with increased axonal outgrowth in cultured sensory neurons. Homozygous deletion caused early embryonic lethality. These experiments demonstrate that monoallelic disruption of a nucleolin functional domain is sufficient to alter neuronal development and growth (Doron-Mandel et al., 2021).

Additional zebrafish experiments demonstrated that homozygous *ncl* deficiency causes severe craniofacial abnormalities, including mandibulofacial hypoplasia, associated with impaired neural crest-derived skeletal development. The abnormalities resulted partly from reduced *fgf8a* mRNA stability and dysregulated FGF signaling and were partially rescued by exogenous *FGF8* treatment (Dash et al., 2022).

**Biological evidence.** Nucleolin regulates neuronal growth through kinesin-dependent transport of mRNAs to axons. Experimental disruption of its axonal localization alters the distribution of transcripts involved in neuronal growth and survival (Perry et al., 2016; Doron-Mandel et al., 2021). Nucleolin also regulates neural stem-cell differentiation through Wnt signaling and participates in ribosome biogenesis and developmental growth-factor regulation (Dash et al., 2022). These functions provide biological plausibility for neurodevelopmental consequences of *NCL* disruption.

**Interpretation.** Published human evidence includes an individual with autism carrying a de novo frameshift variant with experimentally demonstrated effects on nucleolar localization, as well as two individuals with de novo nonsense variants and developmental or neurological abnormalities. Additional genetic association analyses provide supporting evidence for involvement in ASD. Although the available human cases are limited and do not establish a characteristic syndrome or a uniform disease mechanism, the combination of multiple *de novo* variants in affected individuals, functional evidence for a patient-associated variant, and relevant vertebrate phenotypes provides support for designation of *NCL* as a **Tier 1 gene** for association with NDD.

#### *NLGN2*

**Description.** *NLGN2* encodes neuroligin 2, a postsynaptic cell-adhesion protein that interacts with presynaptic neurexins and regulates the organization and function of inhibitory GABAergic synapses. *NLGN2* recruits postsynaptic scaffolding proteins, including gephyrin, and contributes to the localization of GABA receptors, inhibitory synaptic transmission, and the balance between neuronal excitation and inhibition. Disruption of *NLGN2* has been implicated in neurodevelopmental and neuropsychiatric disorders (Sun et al., 2011; Blundell et al., 2009).

***De novo* variants in published datasets.** *De novo* variants observed in published NDD cohorts:

| **Chromosome** | **Position (hg38)** | **ref** | **alt** | **recurrence** | **cohort** | **annotation** |
| --- | --- | --- | --- | --- | --- | --- |
| 17 | 7414424 | G | A | 1 | DDD13k | missense |
| 17 | 7414442 | G | A | 1 | DDD13k | missense |
| 17 | 7415114 | C | T | 1 | DDD13k | missense |
| 17 | 7408696 | C | A | 1 | GDX | loss-of-function |
| 17 | 7414446 | A | G | 1 | GDX | missense |
| 17 | 7415071 | G | C | 1 | GDX | missense |
| 17 | 7415745 | G | C | 1 | GDX | missense |
| 17 | 7415974 | G | A | 1 | GDX | missense |
| 17 | 7417560 | C | T | 1 | RUMC2k | missense |

**Clinical evidence.** Published human genetic studies support an association between heterozygous *NLGN2* variants and neurodevelopmental disorders. Parente et al. reported a *de novo* heterozygous nonsense variant, p.Tyr147Ter, in an individual with autism, intellectual disability, severe anxiety, obsessive-compulsive behaviors, hyperphagia, obesity, and macrocephaly (Parente et al., 2017).

Shillington et al. subsequently described an individual carrying a *de novo* *NLGN2* missense variant, p.Gly49Arg, with autism, language impairment, anxiety, behavioral abnormalities, and developmental regression associated with catatonia (Shillington et al., 2021). More recently, Zhao et al. reported a child with a de novo *NLGN2* variant presenting with febrile and atypical absence seizures and borderline intellectual functioning, expanding the associated neurological phenotype (Zhao et al., 2023).

Additional evidence comes from a study of schizophrenia identifying rare *NLGN2* missense variants, including p.Arg215His. Functional experiments demonstrated that this variant impairs neurexin binding and GABAergic synapse formation, supporting a potential pathogenic mechanism (Sun et al., 2011).

**Model organism evidence.** Strong vertebrate model-organism evidence supports a role for *NLGN2* in neurological development and function. *Nlgn2* knockout mice exhibit increased anxiety-like behavior, impaired motor coordination, and reduced inhibitory synaptic transmission (Blundell et al., 2009). Additional studies demonstrated delayed developmental milestones, reduced ultrasonic vocalizations in pups, decreased exploratory activity, and impaired rotarod performance, although social behavior was largely preserved (Wöhr et al., 2013).

Mouse models carrying the schizophrenia-associated *Nlgn2* p.Arg215His variant exhibit reduced *NLGN2* protein expression, impaired GABAergic transmission, anxiety-like behavior, and deficits in spatial learning and memory (Chen et al., 2017; Jiang et al., 2018). More recently, Cao et al. demonstrated spontaneous absence seizure-like activity and behavioral arrests in *Nlgn2* knockout mice, associated with impaired thalamocortical GABAergic transmission. These abnormalities were ameliorated by restoring inhibitory signaling or treatment with ethosuximide (Cao et al., 2020).

**Biological evidence.** *NLGN2* is a central organizer of inhibitory postsynaptic specialization and regulates GABAergic synaptic transmission through interactions with presynaptic neurexins, gephyrin, and GABA receptors. Functional studies demonstrate that disease-associated *NLGN2* variants can impair protein trafficking, synapse formation, and inhibitory neurotransmission (Sun et al., 2011; Jiang et al., 2018). Disruption of inhibitory synaptic signaling provides a mechanistic link to epilepsy, autism, anxiety, and other neurodevelopmental phenotypes. Additional biological plausibility comes from other neuroligin-family genes, including *NLGN3* and *NLGN4X*, which are implicated in neurodevelopmental disorders.

**Interpretation.** Published clinical reports describe multiple unrelated individuals with de novo heterozygous *NLGN2* variants and overlapping neurological or neurodevelopmental phenotypes, including autism, intellectual disability, language impairment, anxiety, and epilepsy. Functional studies demonstrate impaired inhibitory synaptic transmission for a disease-associated missense variant, while mouse models show developmental delays, behavioral abnormalities, cognitive impairment, and absence seizure-like activity. Although the number of clinically characterized individuals remains limited and the underlying disease mechanisms may differ between variants, the combination of gene-specific human clinical evidence and strong vertebrate neurological phenotypes supports designation of *NLGN2* as a **Tier 1 gene** for association with NDD.

#### *PPP6R3*

**Description**. *PPP6R3* encodes protein phosphatase 6 regulatory subunit ( also known as *SAPS3*), a regulatory/scaffolding subunit of the protein phosphatase 6 (PP6) holoenzyme. PP6 is a serine/threonine phosphatase involved in phosphorylation-dependent regulation of cellular processes including mitosis, mRNA translation, cell signaling, and stress-response pathways.

***De novo* variants in published datasets**. *de novo* variants observed in eligible published NDD cohorts:

| **Chromosome** | **Position (hg38)** | **ref** | **alt** | **recurrence** | **cohort** | **annotation** |
| --- | --- | --- | --- | --- | --- | --- |
| 11 | 68551123 | G | A | 1 | DDD13k | loss-of-function |
| 11 | 68609613 | T | G | 1 | DDD13k | missense |
| 11 | 68548172 | G | A | 1 | GDX | missense |
| 11 | 68554204 | G | A | 1 | GDX | missense |
| 11 | 68596155 | C | T | 1 | GDX | loss-of-function |
| 11 | 68545026 | T | G | 1 | RUMC2k | loss-of-function |
| 11 | 68567029 | A | G | 1 | RUMC2k | missense |

**Clinical evidence**. No published clinical case reports or case series were identified linking *PPP6R3* variants to neurodevelopmental disorders.

**Model organism evidence**. Vertebrate model-organism evidence supports a role for *PPP6R3* in germline differentiation and reproductive development. In mouse, germline-specific deletion of *Ppp6r3* causes abnormal spermatogonial differentiation and male infertility. Mechanistically, *PPP6R3* directly interacts with *EIF3C* and *EIF4G1* in *KIT*-positive spermatogonia, and loss of *PPP6R3* increases phosphorylation of *EIF3C* and *EIF4G1*, reducing translation of mRNAs associated with spermatogonial differentiation (Fang et al., 2025).

**Biological evidence**. *PPP6R3* functions as a regulatory subunit of the PP6 phosphatase complex, which controls serine/threonine phosphorylation events in cellular signaling and mitotic regulation. The experimentally demonstrated role of *PPP6R3* in spermatogonial differentiation and translation of differentiation-associated mRNAs supports biological relevance to germline cell-state regulation.

**Interpretation**. The findings above support designation of *PPP6R3* as a **Tier 4 gene**. Because *PPP6R3* is involved in spermatogonial differentiation, phosphorylation-dependent regulation of translation, mitotic signaling, and proliferative clonal contexts, we included a **function-based flag for possible relevance to clonal expansions in germline tissues**.

#### *PRKCE*

**Description.** *PRKCE* encodes protein kinase C epsilon (PKCε), a calcium-independent serine/threonine kinase of the novel protein kinase C family. PKCε regulates cellular signaling through phosphorylation of multiple substrates and participates in neuronal development, synaptic plasticity, cell survival, and PI3K–AKT–mTOR signaling. Experimental studies implicate PKCε in dendritic spine formation and regulation of neuronal excitability and behavior (Schaffer et al., 2018; Bao et al., 2026).

***De novo* variants in published datasets.** *De novo* variants observed in published NDD cohorts:

| **Chromosome** | **Position (hg38)** | **ref** | **alt** | **recurrence** | **cohort** | **annotation** |
| --- | --- | --- | --- | --- | --- | --- |
| 2 | 46086241 | G | A | 1 | DDD | missense |
| 2 | 45652204 | C | T | 1 | GDX | missense |
| 2 | 45980310 | G | A | 1 | GDX | missense |
| 2 | 46001442 | G | A | 1 | GDX | missense |
| 2 | 46004593 | G | A | 1 | GDX | missense |
| 2 | 46086283 | G | A | 1 | GDX | missense |
| 2 | 46086315 | G | C | 1 | GDX | missense |
| 2 | 46151104 | G | A | 1 | GDX | missense |
| 2 | 46159717 | CA | C | 1 | GDX | loss-of-function |
| 2 | 45976452 | G | C | 1 | RUMC | missense |

**Clinical evidence.** Alcantara et al. reported a 13-year-old girl with a de novo *PRKCE* missense variant, p.Glu599Lys, and clinical features resembling SHORT syndrome, including short stature, lipoatrophy, characteristic craniofacial features, and hypodontia. Functional experiments demonstrated partial loss of kinase activity and impaired mTORC2-dependent AKT activation. However, the patient had normal developmental milestones and no reported intellectual disability, limiting the relevance of this case to NDD (Alcantara et al., 2017).

Additional reports describe multigene deletions encompassing *PRKCE* in individuals with epilepsy or intellectual disability, although the involvement of neighboring genes prevents attribution of these phenotypes specifically to *PRKCE*. More recently, an international clinical collaboration reported an emerging cohort of more than 15 individuals with *de novo PRKCE* missense variants and a variable developmental phenotype, including congenital heart defects, progeroid features, and neurodevelopmental abnormalities. However, these findings have not yet been published in a peer-reviewed case series. Therefore, evidence establishing a specific heterozygous *PRKCE*-associated NDD remains limited.

**Model organism evidence.** Hodge et al. demonstrated that *Prkce* knockout mice exhibit reduced anxiety-like behavior, altered stress hormone responses, and increased GABA-A receptor sensitivity to neurosteroids (Hodge et al., 2002). Subsequent experiments demonstrated reduced corticotropin-releasing hormone expression in the amygdala of *Prkce*-deficient mice, providing an additional mechanism for the behavioral abnormalities (Lesscher et al., 2008).

More recently, Bao et al. investigated nervous-system-specific *Prkce* knockout mice and demonstrated cerebral and cerebellar atrophy, impaired cognitive performance, motor coordination and learning deficits, and abnormal social behavior. These abnormalities were associated with impaired PI3K–AKT signaling, providing a mechanistic connection between PKCε deficiency and neurological dysfunction (Bao et al., 2026).

**Biological evidence.** *PRKCE* regulates neuronal signaling and synaptic development through multiple pathways. Schaffer et al. demonstrated that PKCε activation reduces dendritic spine formation in immature hippocampal neurons through phosphorylation of *Ephexin5* and activation of *RhoA* signaling, establishing a direct role in early synaptic development (Schaffer et al., 2018). PKCε also participates in PI3K–AKT–mTOR signaling, a pathway extensively implicated in neurodevelopmental disorders. Functional analysis of the SHORT syndrome-associated *PRKCE* p.Glu599Lys variant demonstrated impaired mTORC2-dependent AKT phosphorylation and reduced downstream signaling (Alcantara et al., 2017).

**Interpretation.** *De novo* missense and loss-of-function variants in *PRKCE* were observed in NDD cohorts. Although published human evidence is currently limited to a *de novo* variant associated with SHORT syndrome and nonspecific chromosomal deletions, vertebrate model-organism studies demonstrate direct neurological abnormalities, including altered anxiety-related behavior, cerebral and cerebellar atrophy, impaired cognition, motor deficits, and abnormal social behavior. Experimental studies further establish roles for *PRKCE* in dendritic spine development and PI3K–AKT–mTOR signaling. In the absence of sufficient published clinical evidence for Tier 1 designation, the directly relevant vertebrate neurological phenotypes support designation of *PRKCE* as a **Tier 2 gene** for association with NDD.

#### *RAB14*

**Description**. *RAB14* encodes a small GTPase of the Rab family that regulates intracellular membrane trafficking. *RAB14* participates in trafficking between the Golgi, endosomal, and plasma-membrane compartments and has been implicated in receptor trafficking, endosomal targeting, autophagosome maturation, cytokinesis, mitophagy, and lipid homeostasis.

***De novo* variants in published datasets**. *de novo* variants observed in eligible published NDD cohorts:

| **Chromosome** | **Position (hg38)** | **ref** | **alt** | **recurrence** | **cohort** | **annotation** |
| --- | --- | --- | --- | --- | --- | --- |
| 9 | 121192197 | A | C | 1 | DDD13k | missense |
| 9 | 121190638 | G | A | 3 | GDX | missense |
| 9 | 121190638 | G | A | 2 | RUMC2k | missense |
| 9 | 121192197 | A | C | 1 | RUMC2k | missense |

**Clinical evidence**. In Solve-RD, two male individuals with neurodevelopmental phenotypes carried *de novo* *RAB14* variants. One individual carried *RAB14* p.Thr67Met and presented with mild global developmental delay without facial dysmorphism or congenital anomalies. This variant was reported as absent from gnomAD, predicted deleterious, and observed *de novo* in at least four additional individuals with developmental disorders. A second individual carried *RAB14* p.Leu27Trp and presented with mild intellectual disability and subtle facial dysmorphism, including a high square-shaped forehead, downslanting palpebral fissures, and a low-hanging columella.

Additional clinical support comes from clinical curation of two RUMC patients affected by intellectual disability (included in the present study). Because these carriers come from cohorts used in the discovery analysis, this evidence is interpreted as phenotypic consistency of mutation carriers studied here.

**Model organism evidence**. Not identified.

**Biological evidence**. The *KIF16B*/*Rab14* motor complex mediates Golgi-to-endosome trafficking of fibroblast growth factor receptor-containing vesicles during early embryonic development. Disruption of this trafficking pathway impairs FGFR transport and is associated with failure of epiblast and primitive endoderm lineage development in mouse early embryogenesis. *RAB14* regulates membrane trafficking pathways that are relevant to development and neuronal function. *RAB14*-dependent trafficking has been implicated in FGFR localization, endosomal targeting, cytokinesis, autophagosome maturation, mitophagy, and lipid trafficking. These pathways are important for receptor signaling, cell polarity, organelle homeostasis, and cellular remodeling. (Haga et al., 2025; Wang et al., 2024; Momtaz et al., 2025; Zhong et al., 2026; Tan et al., 2018).

**Interpretation**. Multiple recurrent de novo missense variants in *RAB14* were observed in NDD cohorts, including recurrent variants corresponding to p.Thr67Met and p.Leu27Trp. Published cohort-level statistical evidence, Solve-RD genotype-phenotype data, DECIPHER/RUMC patient-overlap evidence, and clinical database annotations support *RAB14* as a monoallelic developmental-disorder gene. Although direct *RAB14*-specific vertebrate neurodevelopmental model evidence remains limited, biological studies support a role for *RAB14*-containing trafficking machinery in developmental signaling and intracellular membrane transport. Therefore, we designated *RAB14* as a **Tier 1 gene for association with NDD**.

Because *RAB14* had prior statistical evidence for association with developmental disorders in Kaplanis et al. (2020) and is listed in clinical gene-disease resources as a *RAB14*-related developmental-disorder gene, we included a **flag for existing systematic evidence** in the description of results.

#### *RARA*

**Description.** *RARA* encodes retinoic acid receptor alpha (RARα), a ligand-dependent nuclear transcription factor that regulates gene expression through heterodimerization with retinoid X receptors. Retinoic acid signaling plays important roles in embryonic development, cellular differentiation, and nervous-system formation. *RARA* also regulates neuronal synaptic plasticity, dendritic protein synthesis, and activity-dependent synaptic remodeling (Sarti et al., 2012; Park et al., 2018a; Hsu et al., 2019).

***De novo* variants in published datasets.** *De novo* variants observed in published NDD cohorts:

| **Chromosome** | **Position (hg38)** | **ref** | **alt** | **recurrence** | **cohort** | **annotation** |
| --- | --- | --- | --- | --- | --- | --- |
| 17 | 40356054 | T | G | 1 | DDD13k | missense |
| 17 | 40354326 | A | C | 1 | GDX | missense |
| 17 | 40354354 | C | T | 1 | GDX | missense |

**Clinical evidence.** Published human genetic studies support an association between heterozygous *RARA* variants and syndromic developmental abnormalities. Jakubiuk-Tomaszuk et al. reported a girl carrying a *de novo RARA* missense variant, p.Arg276Trp, with developmental delay, muscular hypotonia, chorioretinal and iris coloboma, congenital cardiovascular and renal abnormalities, and dysmorphic features. Brain MRI demonstrated mild structural abnormalities. Molecular modeling suggested that the variant disrupts retinoic acid binding (Jakubiuk-Tomaszuk et al., 2019).

Subsequently, Timberlake et al. identified the same *de novo RARA* missense variant, p.Gly289Arg, in two unrelated individuals with severe syndromic craniosynostosis. Both individuals had additional congenital abnormalities, including limb and craniofacial malformations, with neurological manifestations including developmental delay, hypotonia, and seizures reported within the clinical spectrum. The recurrence of the identical variant in unrelated individuals with overlapping phenotypes provided strong evidence for an association with syndromic craniosynostosis. The authors proposed a gain-of-function mechanism based on structural considerations, although direct functional validation was not performed (Timberlake et al., 2023).

**Model organism evidence.** Experiments demonstrated that conditional deletion of *Rara* in hippocampal CA1 neurons alters long-term potentiation and depression following environmental enrichment, resulting in enhanced hippocampus-dependent memory performance but reduced learning flexibility. These effects were associated with altered ERK–mTOR signaling and activity-dependent protein synthesis (Hsu et al., 2019). Earlier studies established that *RARA* is required for retinoic acid-dependent homeostatic synaptic plasticity in hippocampal neurons (Sarti et al., 2012).

**Biological evidence.** *RARA* regulates transcriptional programs involved in embryonic patterning, neuronal differentiation, and tissue morphogenesis. Retinoic acid signaling is particularly important for nervous-system development and neuronal connectivity. In mature neurons, *RARA* additionally regulates activity-dependent dendritic protein synthesis, AMPA receptor trafficking, and synaptic plasticity (Sarti et al., 2012; Park et al., 2018a; Hsu et al., 2019). Pathogenic variants in other components of retinoic acid signaling, including *RARB*, cause syndromic developmental disorders with intellectual disability and neurological abnormalities. These findings provide biological plausibility for neurodevelopmental consequences of *RARA* disruption.

**Interpretation.** *De novo* missense variants in *RARA* were observed in NDD cohorts. Published human evidence identifies multiple individuals with de novo heterozygous *RARA* variants and syndromic developmental abnormalities, including developmental delay, hypotonia, and neurological manifestations. The recurrence of an identical de novo missense variant in two unrelated individuals with overlapping congenital phenotypes provides additional gene-specific clinical support. Vertebrate studies independently demonstrate impaired sensory processing, altered learning flexibility, and abnormal synaptic plasticity following *Rara* disruption. Although the clinical phenotype is predominantly multisystemic and the pathogenic effects of individual missense variants remain incompletely characterized, the available human clinical and vertebrate neurological evidence supports designation of *RARA* as a **Tier 1 gene** for association with NDD.

#### *RING1*

**Description.** *RING1*, also known as *RING1A*, encodes a RING-domain E3 ubiquitin ligase and core catalytic component of Polycomb repressive complex 1 (PRC1). Together with its paralog *RNF2*/*RING1B*, *RING1* catalyzes monoubiquitination of histone H2A at lysine 119 (H2AK119ub1), regulating chromatin organization, transcriptional repression, and developmental gene expression. Disruption of *RING1* activity has been implicated in neurodevelopmental abnormalities through altered epigenetic regulation (Pierce et al., 2018; Ryan et al., 2024).

***De novo* variants in published datasets.** *De novo* variants observed in published NDD cohorts:

| **Chromosome** | **Position (hg38)** | **ref** | **alt** | **recurrence** | **cohort** | **annotation** |
| --- | --- | --- | --- | --- | --- | --- |
| 6 | 33209784 | C | A | 1 | DDD13k | missense |
| 6 | 33209959 | G | A | 1 | GDX | missense |

**Clinical evidence.** Pierce et al. reported a girl carrying a *de novo* heterozygous *RING1* missense variant, p.Arg95Gln, with syndromic neurodevelopmental abnormalities including microcephaly, intellectual disability, delayed cognitive and social development, and adolescent-onset psychotic symptoms. Functional experiments demonstrated that the variant impairs nucleosomal H2A monoubiquitination, and patient-derived lymphoblastoid cells showed significantly reduced H2A ubiquitination despite preserved *RING1* protein abundance (Pierce et al., 2018).

More recently, Borges et al. identified 11 additional individuals carrying *RING1* missense variants through analyses of clinical and genetic databases, expanding the available human evidence. Functional experiments demonstrated that several *RING1* variants, including p.Lys94Glu and p.Arg95Gln, disrupt H2AK119 ubiquitination. However, five of the additional variant carriers also harbored variants in other established NDD-associated genes, complicating attribution of their phenotypes specifically to *RING1* (Borges et al., 2026).

**Model organism evidence.** Experimental studies provide evidence for a role for *RING1* in neuronal development. Pierce et al. introduced a mutation equivalent to human *RING1* p.Arg95Gln into the C. elegans ortholog *spat-3*. Mutant animals exhibited defective neuronal migration and axon guidance, including abnormal midline crossing. Importantly, heterozygous animals also exhibited neuronal abnormalities, supporting functional consequences of monoallelic disruption (Pierce et al., 2018).

Vertebrate studies support the involvement of PRC1 in brain development. Conditional deletion of *Ring1b* or combined deletion of *Ring1a* and *Ring1b* in mouse neuroepithelial cells disrupts dorsoventral patterning of the developing telencephalon through altered BMP, Wnt, and *Shh* signaling (Eto et al., 2020). However, single-gene *Ring1a* knockout mice are viable and do not exhibit comparable neurological abnormalities, indicating partial functional redundancy with *Ring1b*.

**Biological evidence.** *RING1* regulates epigenetic silencing through PRC1-dependent histone H2A monoubiquitination. Ryan et al. generated human embryonic stem-cell and neural progenitor models carrying the pathogenic p.Arg95Gln variant and demonstrated reduced H2AK119ub1, delayed DNA double-strand break repair, and impaired cell-cycle progression during neurogenesis. These findings suggest that *RING1*-dependent histone ubiquitination is important for genome maintenance and proliferation of neural progenitor cells (Ryan et al., 2024).

**Interpretation.** *De novo* missense variants in *RING1* were observed in NDD cohorts, including the previously characterized p.Arg95Gln variant. Published human evidence identifies individuals with *RING1* variants and neurodevelopmental abnormalities, including microcephaly, intellectual disability, and neuropsychiatric manifestations. The gene-specific human clinical evidence and functional validation support designation of *RING1* as a **Tier 1 gene** for association with NDD.

#### *SEPTIN2*

**Description**. *SEPTIN2* encodes a member of the septin family of GTP-binding cytoskeletal proteins that assemble into higher-order filamentous structures.

***De novo* variants in published datasets**. *de novo* variants observed in eligible published NDD cohorts:

| **Chromosome** | **Position (hg38)** | **ref** | **alt** | **recurrence** | **cohort** | **annotation** |
| --- | --- | --- | --- | --- | --- | --- |
| 2 | 241326087 | G | A | 1 | DDD13k | missense |
| 2 | 241348180 | A | G | 1 | DDD13k | missense |
| 2 | 241326069 | G | A | 1 | GDX | missense |
| 2 | 241336062 | C | G | 1 | GDX | missense |
| 2 | 241348180 | A | G | 1 | GDX | missense |

**Clinical evidence**. Pathogenic *SEPTIN2* variants have been reported in seven individuals from six families, including five unrelated individuals and one mother-daughter duo, with most affected individuals presenting with cognitive impairment or developmental delay. Reported features included mild intellectual disability or global developmental delay, with variable additional findings such as ptosis, conductive hearing loss, cleft palate, intrauterine growth restriction, and other syndromic features. Functional analyses showed that disease-associated *SEPTIN2* variants impair axon initial segment maintenance and neuronal polarity, including loss of Ankyrin-G localization at the AIS, aberrant *MAP2* localization into the distal axon, axonal shortening, and electrophysiological hypoexcitability (Weiss et al., 2026).

**Model organism evidence**. Mouse (multiple independent studies) Key Neurological Phenotypes: Neural tube defects and ciliogenesis: *Septin2* knockdown impairs neural tube closure and ciliogenesis through disruption of the *septin2*-6-7 complex and altered GTP binding activity (Toriyama et al., 2017). Myelin integrity: Conditional knockout of septin-regulating proteins (*CDC42*-effector proteins) leads to myelin pathology with outfoldings and disorganized septin filaments, including reduced *SEPTIN2* abundance (Hümmert et al., 2026).

**Biological evidence**. *SEPTIN2* forms higher-order cytoskeletal scaffolds and participates in compartmentalization of specialized neuronal domains. Disease-associated *SEPTIN2* variants are predicted to disrupt Septin-2 homodimerization and septin-octamer assembly, and experimentally ablate binding between Septin-2 and the neuron-specific domain of Ankyrin-G (Weiss et al., 2026). *SEPTIN2* also contributes to ciliogenesis and neural-tube closure, linking it to early developmental morphogenesis (Toriyama et al., 2017), and *SEPTIN2*-containing septin filaments are components of CNS myelin architecture (Hümmert et al., 2026).

**Interpretation**. Multiple *de novo* missense variants in *SEPTIN2* were observed in the studied NDD cohorts. Published human evidence identifies pathogenic *SEPTIN2* variants in individuals with cognitive impairment or developmental delay, and functional studies show that these variants disrupt AIS organization, neuronal polarity, axonal morphology, and excitability. Vertebrate developmental and myelin studies provide additional support for *SEPTIN2*-containing septin complexes in nervous-system development and structural maintenance. Therefore, we designated *SEPTIN2* as a **Tier 1 gene for association with NDD**.

#### *SERPINA9*

**Description.** *SERPINA9*, also known as centerin or *GCET1*, encodes a serine protease inhibitor predominantly expressed in germinal-center B cells. *SERPINA9* belongs to the serpin family and inhibits trypsin-like serine proteases, including trypsin, thrombin, and plasmin. Its established biological functions are associated with germinal-center B-cell activity and immune regulation (Frazer et al., 2000; Pan et al., 2003; Paterson et al., 2007).

**Clinical evidence.** No published clinical case reports or case series establishing an association between germline *SERPINA9* variants and neurodevelopmental disorders were identified.

**Model organism evidence.** No vertebrate model-organism phenotypes directly supporting a role for *SERPINA9* in neurodevelopment were identified.

**Biological evidence.** None identified.

**Interpretation.** **Tier 4 gene** for association with NDD.

#### *SLC18A3*

**Description**. *SLC18A3* encodes the vesicular acetylcholine transporter, which loads acetylcholine into synaptic vesicles for regulated release. *SLC18A3* functions together with *CHAT*, which synthesizes acetylcholine, and *SLC5A7*, which mediates high-affinity choline uptake, to support cholinergic neurotransmission at the neuromuscular junction and in central and peripheral cholinergic circuits.

***De novo* variants in published datasets**. *de novo* variants observed in eligible published NDD cohorts:

| **Chromosome** | **Position (hg38)** | **ref** | **alt** | **recurrence** | **cohort** | **annotation** |
| --- | --- | --- | --- | --- | --- | --- |
| 10 | 49611396 | C | A | 3 | GDX | missense |
| 10 | 49611579 | C | T | 1 | GDX | missense |
| 10 | 49612005 | C | T | 1 | GDX | missense |
| 10 | 49611181 | C | G | 1 | UDN | missense |

**Clinical evidence**. Exists only for recessive form due to loss-of-function variants.

**Model organism evidence**. Mouse models support an essential role for *SLC18A3*/VAChT in cholinergic neurotransmission. Complete loss of VAChT function is incompatible with normal development or survival, consistent with the severe fetal akinesia and congenital myasthenic phenotypes observed in humans with biallelic *SLC18A3* disruption. VAChT-deficient and hypomorphic mouse models also show neuromuscular, autonomic, and behavioral consequences of impaired acetylcholine vesicular transport.

**Biological evidence**. *SLC18A3* encodes the vesicular acetylcholine transporter required for packaging acetylcholine into synaptic vesicles before release (Lawal et al., 2013). Biallelic human *SLC18A3* variants cause presynaptic congenital myasthenic syndrome by impairing vesicular acetylcholine transport (O'Grady et al., 2016), and more severe loss-of-function alleles can cause fetal akinesia deformation sequence (Hakonen et al., 2019).

**Interpretation**. Biological plausibility together with recessive disease associated with *SLC18A3* support its designation as a **Tier 3 gene for association with NDD**.

#### *SLC39A8*

**Description.** *SLC39A8* encodes *ZIP8*, a transmembrane metal-ion transporter involved in cellular uptake of manganese, zinc, iron, and other divalent cations. *SLC39A8* is essential for manganese homeostasis, which supports multiple enzymatic processes, including protein glycosylation and mitochondrial function. Biallelic pathogenic variants cause a congenital disorder of glycosylation characterized by intellectual disability, developmental delay, and neurological abnormalities (Boycott et al., 2015; Park et al., 2015).

***De novo* variants in published datasets.** *De novo* variants observed in published NDD cohorts:

| **Chromosome** | **Position (hg38)** | **ref** | **alt** | **recurrence** | **cohort** | **annotation** |
| --- | --- | --- | --- | --- | --- | --- |
| 4 | 102307593 | C | T | 1 | DDD13k | missense |
| 4 | 102267942 | G | T | 1 | GDX | loss-of-function |
| 4 | 102267989 | C | T | 1 | GDX | missense |
| 4 | 102307578 | G | A | 1 | GDX | missense |
| 4 | 102307583 | TGACAGGAATCCATATCCCCAAACTGTGG | T | 1 | GDX | loss-of-function |
| 4 | 102344482 | C | G | 1 | GDX | missense |

**Clinical evidence.** Biallelic *SLC39A8* variants are an established cause of intellectual disability with cerebellar atrophy and congenital disorders of glycosylation. Boycott et al. identified affected individuals with intellectual disability, developmental delay, hypotonia, strabismus, and cerebellar atrophy carrying homozygous *SLC39A8* variants (Boycott et al., 2015). Independently, Park et al. reported individuals with compound heterozygous variants presenting with severe psychomotor delay, infantile spasms, craniofacial abnormalities, hearing loss, and biochemical evidence of manganese deficiency and impaired protein glycosylation (Park et al., 2015).

**Model organism evidence.** Strong vertebrate model-organism evidence supports a role for *SLC39A8* in brain development. Choi et al. demonstrated that neuron-specific *Slc39a8* knockout mice exhibit reduced brain manganese concentrations, abnormal cerebellar morphogenesis, impaired Purkinje-cell dendritic arborization, reduced neurogenesis, increased apoptosis, and motor coordination deficits. These findings establish a direct connection between neuronal *SLC39A8* deficiency, manganese homeostasis, and cerebellar development (Choi et al., 2024).

Additional experiments demonstrated that inducible *Slc39a8* deletion impairs manganese uptake across the blood–brain barrier, substantially reducing brain manganese accumulation (Liu et al., 2023a). Furthermore, knock-in mice carrying the schizophrenia-associated p.Ala391Thr-equivalent variant exhibit reduced cortical dendritic spine density and altered brain metal homeostasis (Li et al., 2022c).

**Biological evidence.** *SLC39A8* regulates manganese availability for multiple enzymes, including manganese-dependent glycosyltransferases and mitochondrial superoxide dismutase. Deficiency disrupts protein glycosylation and mitochondrial homeostasis, providing a mechanistic explanation for the neurological abnormalities observed in affected individuals (Park et al., 2015; Park et al., 2018b). Experimental studies of the schizophrenia-associated p.Ala391Thr variant demonstrate altered glycosylation of numerous brain proteins, including proteins involved in neuronal signaling and synaptic function (Mealer et al., 2022)..

**Interpretation.** Vertebrate model-organism studies provide direct evidence for neurological consequences of *SLC39A8* disruption, including impaired cerebellar development, altered dendritic morphology, and motor deficits. Additional common-variant associations and functional studies demonstrate dosage-sensitive effects on brain metal homeostasis and synaptic biology. In the absence of sufficient clinical evidence for a dominant association, the strong vertebrate neurological phenotypes support designation of *SLC39A8* as a **Tier 2 gene** for association with NDD.

#### *SUMO2*

**Description**. *SUMO2* is a small ubiquitin-like modifier protein that functions as a post-translational modification factor, conjugating to target proteins to regulate their stability, localization, and protein-protein interactions. *SUMO2* plays critical roles in proteostasis, DNA damage response, and cellular stress responses, with emerging evidence for functions in neuronal development and synaptic plasticity.

***De novo* variants in published datasets**. *de novo* variants observed in eligible published NDD cohorts:

| **Chromosome** | **Position (hg38)** | **reference** | **alternative** | **recurrence** | **cohort** | **annotation** |
| --- | --- | --- | --- | --- | --- | --- |
| 17 | 75174804 | A | G | 1 | DDD13k | missense |
| 17 | 75174801 | C | G | 1 | GDX | missense |
| 17 | 75181056 | C | T | 1 | GDX | loss-of-function |

**Clinical evidence**. Limited human evidence has been reported for *SUMO2*. An ASHG 2022 abstract described a family with a proband and affected mother carrying a heterozygous start-codon variant, predicted to affect translation initiation. Reported features included a complex developmental phenotype with skeletal abnormalities, syndactyly, and cardiac defects.

**Model organism evidence**. Mouse and experimental model evidence supports roles for *SUMO2* in development and neuronal function. The ASHG 2022 abstract reported that *SUMO2* knockdown in animal studies resulted in embryonic lethality and altered expression of embryonic development genes, including *CDX2*, *OCT4*, and *NANOG*. Elevated *SUMO2* expression in an Alzheimer’s disease mouse model prevented cognitive impairment, synaptic impairment, and long-term potentiation deficits without altering amyloid pathology (Fioriti et al., 2025).

**Biological evidence**. *SUMO2*/3 modification participates in protein-quality control through SUMO-targeted ubiquitin ligases that preferentially recognize poly-*SUMO2*/3-modified proteins and promote ubiquitylation and degradation (Wang et al., 2023a). *SUMO2* has also been implicated in inflammasome regulation through *TRIM28*-mediated *NLRP3* SUMOylation (Qin et al., 2021), genome stability through *DHX9*-associated suppression of R-loop accumulation (Yang et al., 2024), mitochondrial dynamics through *SUMO2*/3-dependent regulation of *Drp1* (Chen et al., 2024), and synaptic function in Alzheimer’s disease models (Fioriti et al., 2025).

**Interpretation**. Human clinical evidence is currently limited to a single ASHG-reported family with a heterozygous start-codon variant and a complex developmental phenotype, without independent case-series replication or functional validation. Model and biological evidence support roles for *SUMO2* in embryonic development, proteostasis, genome stability, mitochondrial dynamics, synaptic function, and cognition. In the absence of sufficient clinical evidence for Tier 1 designation, the available model-organism and biological evidence supports designation of *SUMO2* as a **Tier 2 gene for association with NDD**.

#### *SUPT6H*

**Description.** *SUPT6H* encodes *SPT6*, an RNA polymerase II-associated transcription elongation factor and histone chaperone involved in nucleosome organization, transcriptional regulation, and maintenance of chromatin integrity. *SUPT6H* interacts with *IWS1* and *SETD2*, participating in transcription-coupled histone H3K36 methylation (Yoh et al., 2008).

***De novo* variants in published datasets.** *De novo* variants observed in the supplied NDD cohorts:

| **Chromosome** | **Position (hg38)** | **ref** | **alt** | **recurrence** | **cohort** | **annotation** |
| --- | --- | --- | --- | --- | --- | --- |
| 17 | 28675098 | G | A | 1 | DDD13k | synonymous |
| 17 | 28678566 | C | G | 1 | DDD13k | missense |
| 17 | 28686727 | A | G | 1 | DDD13k | missense |
| 17 | 28689413 | G | A | 1 | DDD13k | loss-of-function |
| 17 | 28699816 | G | A | 1 | DDD13k | missense |
| 17 | 28701112 | C | T | 1 | DDD13k | missense |
| 17 | 28675061 | C | T | 1 | GDX | missense |
| 17 | 28677719 | G | A | 1 | GDX | missense |
| 17 | 28681893 | G | A | 1 | GDX | missense |
| 17 | 28699842 | G | A | 1 | GDX | missense |
| 17 | 28678935 | C | T | 1 | RUMC2k | missense |

**Clinical evidence.** Carabelli et al. (2026) reviewed 18 previously reported heterozygous *SUPT6H* variants, including one nonsense and 17 missense variants, identified in individuals with developmental disorders, autism, congenital heart disease, or orofacial clefting. Computational structural modeling predicted disruptive effects for several missense variants, but functional validation of the individual variants was not performed.

**Model organism evidence.** In mice, systemic heterozygous deletion of *Supt6* resulted in embryonic lethality. Conditional deletion in parvalbumin-positive GABAergic interneurons produced severe neurological abnormalities in homozygous mutants, including impaired gait, tremors, spontaneous seizure-like behaviors, reduced brain size, and premature death. Heterozygous conditional mutants exhibited depression-like behavioral abnormalities, impaired nest building, and reduced numbers of parvalbumin-positive neurons in hippocampal and cortical regions (Carabelli et al., 2026). In zebrafish, an embryonic-lethal spt6 nonsense mutation disrupted neural differentiation and multiple developmental processes, with rescue following injection of wild-type spt6 mRNA (Kok et al., 2007).

**Biological evidence.** *SUPT6H* regulates transcription elongation and chromatin organization through its interactions with RNA polymerase II, *IWS1*, and *SETD2*, the latter being an established neurodevelopmental disorder gene (Yoh et al., 2008; Carabelli et al., 2026). *SUPT6H* also interacts with *S100A10* and other proteins involved in neuronal signaling and chromatin regulation. These functions support biological plausibility for an association with neurodevelopmental and neurobehavioral phenotypes (Carabelli et al., 2026).

**Interpretation.** Although the human genetic findings suggest a possible association between heterozygous *SUPT6H* variants and neurodevelopmental disorders, independent clinical validation remains limited. The strong neurological and behavioral phenotypes observed in conditional mouse mutants, together with zebrafish developmental abnormalities, provide direct vertebrate-model evidence supporting an NDD association. These findings support designation of *SUPT6H* as a **Tier 2 gene**.

#### *THEGL* aka *SPMAP2L*

**Description**. *THEGL*, also known as *SPMAP2L*, encodes sperm microtubule-associated protein 2-like, a poorly characterized protein with testis-enriched annotation. Its molecular function remains largely unresolved.

***De novo* variants in published datasets**. *de novo* variants observed in eligible published NDD cohorts:

| **Chromosome** | **Position (hg38)** | **ref** | **alt** | **recurrence** | **cohort** | **annotation** |
| --- | --- | --- | --- | --- | --- | --- |
| 4 | 56530885 | G | A | 1 | DDD13k | missense |
| 4 | 56596511 | G | T | 1 | DDD13k | missense |
| 4 | 56552548 | G | A | 1 | GDX | loss-of-function |
| 4 | 56559498 | T | C | 3 | GDX | missense |

**Clinical evidence**. None identified.

**Model organism evidence**. None identified.

**Biological evidence**. None identified.

**Interpretation**. No supporting clinical, model-organism, pathway, functional, or independent genetic evidence was identified that would support assignment to a higher NDD evidence tier. These findings support designation of *THEGL/SPMAP2L* as a **Tier 4 gene**.

Because ***THEGL*/*SPMAP2L*** has testis-enriched annotation and is related to spermatid/sperm-associated proteins, we included a **function-based flag for possible relevance to clonal expansions in spermatogonia** or other germline processes.

#### *XPO1*

**Description.** *XPO1* (also known as *CRM1*) encodes exportin-1, a major nuclear export receptor responsible for the RanGTP-dependent transport of proteins and RNA-associated complexes from the nucleus to the cytoplasm. *XPO1* also participates in mitotic spindle organization and cell division.

***De novo* variants in published datasets.** *De novo* variants observed in eligible published NDD cohorts:

| **Chromosome** | **Position (hg38)** | **ref** | **alt** | **recurrence** | **cohort** | **annotation** |
| --- | --- | --- | --- | --- | --- | --- |
| 2 | 61482439 | T | C | 1 | DDD13k | synonymous |
| 2 | 61483973 | C | T | 1 | DDD13k | missense |
| 2 | 61488252 | T | G | 1 | DDD13k | missense |
| 2 | 61496992 | T | C | 1 | DDD13k | missense |
| 2 | 61485925 | A | G | 1 | GDX | missense |
| 2 | 61488619 | A | T | 1 | GDX | missense |
| 2 | 61488648 | C | T | 1 | GDX | missense |
| 2 | 61492956 | G | T | 1 | GDX | missense |
| 2 | 61495575 | T | A | 1 | GDX | synonymous |

**Clinical evidence.** van Oirsouw et al. (2025) described 22 individuals with confirmed *de novo* heterozygous *XPO1* variants, comprising 11 putative loss-of-function variants and 11 coding-altering variants (10 missense and one in-frame deletion). Affected individuals exhibited an overlapping neurodevelopmental phenotype characterized by developmental delay and/or intellectual disability (19/22), speech delay (18/22), motor delay (15/20), microcephaly (14/22), behavioral abnormalities (11/22), and structural brain abnormalities (8/19). Functional evaluation confirmed abnormal splicing for one variant using patient-derived RNA and reduced protein stability for selected coding-altering variants. These findings established an autosomal dominant *XPO1*-related neurodevelopmental disorder. Earlier evidence implicated *XPO1* haploinsufficiency in the neurodevelopmental and microcephaly phenotypes associated with 2p15p16.1 microdeletion syndrome, including functional abnormalities in patient-derived cells (Bagheri et al., 2016; Miceli et al., 2023).

**Model organism evidence.** Knockdown of *xpo1a* in zebrafish caused abnormal embryonic development, reduced head size, and structural brain abnormalities, including abnormal hindbrain cavity formation (Bagheri et al., 2016). In mouse embryonic cortex, experimental inhibition or knockdown of *Xpo1*/*Crm1* disrupted mitotic progression of cortical neural progenitors and increased apoptosis, supporting a role in cortical development (Li et al., 2020). In *Drosophila*, ubiquitous and neuronal knockdown of the *XPO1* ortholog *embargoed* caused developmental delay and early lethality, while GABAergic neuron-specific knockdown impaired habituation learning (van Oirsouw et al., 2025).

**Biological evidence.** *XPO1* regulates nucleocytoplasmic transport of numerous protein and RNA cargoes and contributes to mitotic spindle organization. Loss of *XPO1* function can impair nuclear export and neural progenitor proliferation. Patient-derived lymphoblastoid cells carrying deletions involving *XPO1* exhibited abnormal nuclear accumulation of a ribosomal protein cargo, supporting a dosage-sensitive nuclear export mechanism (Bagheri et al., 2016). *XPO1* is strongly constrained against both loss-of-function and missense variation in population datasets (van Oirsouw et al., 2025).

**Interpretation.** The identification of 22 individuals with de novo heterozygous *XPO1* variants and overlapping neurodevelopmental phenotypes provides substantial independent clinical evidence for an autosomal dominant *XPO1*-related neurodevelopmental disorder. Supporting zebrafish, mouse, and Drosophila studies establish roles for *XPO1* in neural development and function. These findings support designation of *XPO1* as a **Tier 1 gene** for association with NDD.

#### *ZNF207*

**Description.** *ZNF207*, also known as *BuGZ*, encodes a zinc finger protein that regulates mitotic chromosome alignment through interaction with *BUB3* and also participates in transcriptional regulation, RNA splicing, and maintenance of stem-cell pluripotency (Jiang et al., 2014; Fang et al., 2018; Malla et al., 2022).

***De novo* variants in published datasets.** *De novo* variants observed in eligible published NDD cohorts:

| **Chromosome** | **Position (hg38)** | **ref** | **alt** | **recurrence** | **cohort** | **annotation** |
| --- | --- | --- | --- | --- | --- | --- |
| 17 | 32360714 | A | G | 1 | DDD13k | missense |
| 17 | 32351845 | A | G | 1 | GDX | missense |
| 17 | 32351880 | A | G | 1 | GDX | missense |

**Clinical evidence.** None identified.

**Model organism evidence.** Mouse knockout phenotyping through the International Mouse Phenotyping Consortium identified complete preweaning lethality and additional skeletal, hematological, and metabolic abnormalities in *Zfp207* mutants, without a reported specific neurological or behavioral phenotype. In cultured mouse embryonic stem cells, *Zfp207* depletion impaired neuroectodermal differentiation and disrupted pluripotency-associated alternative splicing and *OCT4* protein stability (Malla et al., 2022).

**Biological evidence.** In human embryonic stem cells, *ZNF207* interacts with pluripotency-associated transcription factors, including *OCT4* and *SOX2*, and regulates ectodermal specification through transcriptional control of neuronal factors such as *OTX2*. *ZNF207* knockdown significantly impaired ectodermal differentiation, which could be partially rescued by *OTX2* overexpression (Fang et al., 2018). Mouse embryonic stem-cell experiments independently demonstrated that *ZFP207* is required for neural lineage specification and regulates alternative splicing and RNA export (Malla et al., 2022). *ZNF207* additionally interacts with *BUB3* to regulate spindle assembly and chromosome segregation, providing a broader mechanistic connection to developmental cell proliferation (Jiang et al., 2014).

**Interpretation.** Although rare variants and chromosomal deletions involving *ZNF207* have been reported in individuals with neurodevelopmental phenotypes, the available clinical observations do not establish a specific gene-disease association. Experimental studies demonstrate a direct role for *ZNF207* in ectodermal differentiation and neural lineage specification, providing biologically relevant evidence for an NDD association. However, in the absence of a sufficiently relevant in vivo vertebrate neurological or neurodevelopmental phenotype, these findings support designation of *ZNF207* as a **Tier 3 gene** for association with NDD.

#### *ZNF483*

**Description.** *ZNF483*, also known as *ZKSCAN16*, encodes a KRAB- and SCAN-domain-containing zinc finger protein implicated in transcriptional regulation. *ZNF483* interacts with methyl-CpG-binding protein 2 (*MeCP2*), an established neurodevelopmental disorder-associated protein, and has been implicated in neuronal differentiation (Yasui et al., 2021).

***De novo* variants in published datasets.** *De novo* variants observed in eligible published NDD cohorts:

| **Chromosome** | **Position (hg38)** | **ref** | **alt** | **recurrence** | **cohort** | **annotation** |
| --- | --- | --- | --- | --- | --- | --- |
| 9 | 111543145 | A | G | 1 | DDD13k | missense |
| 9 | 111527657 | A | C | 1 | GDX | missense |
| 9 | 111530912 | G | A | 1 | GDX | synonymous |
| 9 | 111542232 | G | A | 1 | GDX | missense |
| 9 | 111542956 | A | G | 1 | GDX | missense |
| 9 | 111543076 | C | G | 1 | GDX | missense |
| 9 | 111527655 | C | T | 1 | RUMC2k | missense |

**Clinical evidence.** Chang et al. (2024) identified *ZNF483* among candidate autism risk genes in a whole-genome sequencing study of Chinese ASD trios, supported by gene enrichment, expression, and network analyses. Gupta et al. (2024) reported a homozygous nonsense variant (p.Arg683Ter) in *ZNF483* in an individual with ASD from a consanguineous Omani family.

**Model organism evidence.** No specific neurological or neurodevelopmental phenotype in an intact vertebrate *ZNF483* loss-of-function model was identified. Mouse P19 embryonal carcinoma cells with CRISPR-mediated *ZNF483* knockout exhibited impaired neuronal differentiation, but these experiments were performed in vitro (Yasui et al., 2021).

**Biological evidence.** *ZNF483* interacts with *MeCP2*, an epigenetic regulator essential for neuronal development and implicated in Rett syndrome. In mouse P19 cells, *ZNF483* knockout reduced cellular proliferation, altered aggregate formation, decreased expression of the neuronal marker NeuN, and changed *MeCP2* phosphorylation patterns. *ZNF483* overexpression increased cytoplasmic localization of *MeCP2*, supporting a role in regulating *MeCP2* localization and neuronal differentiation (Yasui et al., 2021). Independent genetic analyses have additionally prioritized *ZNF483* as a candidate ASD risk gene (Chang et al., 2024; Gupta et al., 2024).

**Interpretation.** Although independent autism sequencing studies have identified *ZNF483* as a candidate gene, the available clinical evidence does not establish a specific heterozygous *ZNF483*-associated neurodevelopmental disorder. Experimental evidence demonstrating regulation of neuronal differentiation and *MeCP2* localization supports biological relevance to NDD. In the absence of a sufficiently relevant in vivo vertebrate phenotype or established clinical association, these findings support designation of *ZNF483* as a **Tier 3 gene** for association with NDD.

### Candidate associations with ASD (exome-wide)

## *AP2S1*

**Description.** *AP2S1* encodes the sigma-2 subunit of the adaptor protein-2 complex, which mediates clathrin-dependent endocytosis of membrane proteins and contributes to neuronal membrane trafficking, synaptic function, and behavioral plasticity.

***De novo* variants in published datasets.** *De novo* variants observed in analyzed ASD cohorts:

| **Chromosome** | **Position (hg38)** | **ref** | **alt** | **recurrence** | **cohort** | **annotation** |
| --- | --- | --- | --- | --- | --- | --- |
| 19 | 46839541 | C | T | 1 | Fu2022 | missense |
| 19 | 46846118 | G | A | 3 | Fu2022 | missense |

**Clinical evidence.** Stevenson et al. (2024) described 26 unrelated individuals carrying five recurrent de novo heterozygous *AP2S1* missense variants (p.Arg10Trp, p.Arg10Gln, p.Lys18Glu, p.Lys18Asn, and p.Arg61His). Eight individuals exhibited atypical behavioral phenotypes, including autism, with ASD diagnoses and autistic features documented among individual patients. All 26 individuals had neurodevelopmental delay, frequently accompanied by speech impairment, epilepsy, and other neurological abnormalities. Functional characterization demonstrated reduced cellular viability for all five variants, impaired clathrin-mediated endocytosis for four variants, and altered interactions with other AP2 complex subunits for four variants.

**Model organism evidence.** Zebrafish *ap2s1* loss-of-function mutants exhibit impaired acoustically evoked habituation learning, altered sensory responsiveness, and abnormal behavioral selection. These phenotypes are relevant to ASD-associated abnormalities in sensory processing, habituation, and behavioral flexibility. Defects were observed across independently generated *ap2s1* mutant alleles, with some behavioral abnormalities also detected in heterozygous animals. Neuronal expression of wild-type *ap2s1* rescued habituation deficits, supporting a direct role in neuronal function (Zúñiga Mouret et al., 2024). Additional experiments demonstrated that *ap2s1* regulates habituation learning through antagonism of dopaminergic signaling (Nelson et al., 2023).

**Biological evidence.** *AP2S1* is a component of the AP2 complex, which regulates clathrin-mediated internalization of transmembrane proteins and contributes to neuronal receptor trafficking and synaptic function. Patient-associated neurodevelopmental variants disrupt AP2 complex interactions and impair endocytosis, providing a plausible mechanism for altered neuronal signaling (Stevenson et al., 2024).

**Interpretation.** Published clinical evidence identifies individuals carrying *de novo* heterozygous *AP2S1* variants with autism or autistic behavioral features, providing direct support for an association with ASD. Variant-specific functional studies demonstrate impaired AP2 complex activity, while zebrafish experiments establish relevant sensory habituation and behavioral phenotypes. Although the principal human clinical study remains available as a preprint, the combined clinical and experimental findings support designation of *AP2S1* as a **Tier 1 gene** for association with ASD.

#### *GABRA1*

**Description.** *GABRA1* encodes the alpha-1 subunit of the GABA-A receptor, a ligand-gated chloride channel that mediates fast inhibitory neurotransmission in the central nervous system. *GABRA1*-containing receptors regulate neuronal excitability, synaptic inhibition, and the activity of neural circuits involved in cognition and behavior.

***De novo* variants in published datasets.** *De novo* variants observed in analyzed ASD cohorts:

| **Chromosome** | **Position (hg38)** | **ref** | **alt** | **recurrence** | **cohort** | **annotation** |
| --- | --- | --- | --- | --- | --- | --- |
| 5 | 161873301 | G | A | 1 | Fu2022 | missense |
| 5 | 161895699 | G | A | 1 | Fu2022 | missense |
| 5 | 161895743 | G | A | 1 | Fu2022 | missense |
| 5 | 161897364 | A | G | 1 | Fu2022 | missense |
| 5 | 161895782 | T | C | 1 | MSSNG | missense |

**Clinical evidence.** Musto et al. (2024) characterized 27 individuals carrying 20 distinct *GABRA1* variants, of whom 24 were included in the final genotype–phenotype analysis after exclusion of three individuals with variants lacking demonstrable functional effects. ASD was reported in 5 of these 24 individuals (21%). Functional characterization of 19 variants demonstrated both loss-of-function and gain-of-function effects on GABA-A receptor activity, supporting pathogenic mechanisms for multiple variants associated with neurodevelopmental phenotypes.

Earlier, Johannesen et al. (2016) described individuals with *GABRA1*-associated epilepsy and variable developmental abnormalities, including a patient with severe developmental delay, absent speech, and autistic features. Gjerulfsen et al. (2023) reported a patient carrying the recurrent p.Arg112Gln variant with diagnosed ASD, psychiatric complications, and treatment-resistant focal epilepsy. Electrophysiological characterization demonstrated reduced GABA sensitivity of receptors containing the variant. More recently, Song et al. (2026a) described a child carrying the heterozygous p.Arg214Cys variant who had been diagnosed with ASD, ADHD, and developmental and epileptic encephalopathy by seven years of age.

**Model organism evidence.** Experimental disruption of *Gabra1* in mice causes abnormalities of inhibitory neurotransmission and seizure susceptibility. *Gabra1*-deficient mice exhibit absence-like epileptic activity and genotype-dependent differences in viability (Arain et al., 2012). In zebrafish, *gabra1* knockdown causes abnormal locomotor activity and altered expression of other GABA-A receptor subunits, with partial rescue following expression of human *GABRA1* (Reyes-Nava et al., 2020). A zebrafish germline nonsense allele produces light-induced hyperlocomotion, altered expression of GABA-A receptor subunits, and abnormalities in proteins involved in synaptic development and vesicle trafficking (Reyes-Nava et al., 2024).

**Biological evidence.** *GABRA1* encodes a principal subunit of neuronal GABA-A receptors, which regulate inhibitory synaptic transmission and excitation–inhibition balance. Functional studies of patient-associated variants demonstrate changes in GABA sensitivity, receptor gating, and, for some variants, receptor expression or trafficking. Musto et al. (2024) identified both gain-of-function and loss-of-function mechanisms among clinically associated variants, demonstrating that *GABRA1*-related neurological phenotypes cannot be attributed to a single uniform molecular effect. Gjerulfsen et al. (2023) demonstrated reduced GABA sensitivity for p.Arg112Gln, while Song et al. (2026a) identified abnormalities of receptor expression and trafficking for several patient-associated variants.

**Interpretation.** Independent clinical reports identify individuals carrying pathogenic heterozygous *GABRA1* variants with diagnosed ASD or autistic features, including five individuals with ASD in the clinical series of Musto et al. (2024). Although epilepsy remains the predominant clinical manifestation and direct evidence for isolated ASD is limited, the documented autism-associated clinical phenotypes provide sufficient support for designation of *GABRA1* as a **Tier 1 gene** for association with ASD.

#### *IGLL5*

**Description.** *IGLL5* encodes immunoglobulin lambda-like polypeptide 5, an immunoglobulin-related protein encoded within the immunoglobulin lambda locus on chromosome 22. *IGLL5* has been implicated in B-cell biology and hematological malignancies, including chronic lymphocytic leukemia, multiple myeloma, and mature B-cell lymphoma (Kasar et al., 2015; White et al., 2018; Hosoi et al., 2024).

***De novo* variants in published datasets.** *De novo* variants observed in analyzed ASD cohorts:

| **Chromosome** | **Position (hg38)** | **ref** | **alt** | **recurrence** | **cohort** | **annotation** |
| --- | --- | --- | --- | --- | --- | --- |
| 22 | 22888098 | G | C | 1 | Fu2022 | missense |
| 22 | 22888132 | C | T | 1 | Fu2022 | synonymous |
| 22 | 22888166 | T | C | 1 | Fu2022 | missense |
| 22 | 22888222 | G | A | 1 | Fu2022 | missense |
| 22 | 22888230 | C | G | 1 | Fu2022 | missense |
| 22 | 22888230 | C | T | 1 | Fu2022 | synonymous |
| 22 | 22888248 | C | G | 1 | Fu2022 | missense |
| 22 | 22888261 | T | G | 1 | Fu2022 | loss-of-function |
| 22 | 22893779 | T | TG | 1 | Fu2022 | frameshift indel |
| 22 | 22888239 | C | G | 1 | MSSNG | missense |
| 22 | 22888249 | C | T | 1 | MSSNG | synonymous |

**Clinical evidence.** None identified

**Model organism evidence.** None identified

**Biological evidence.** None identified.

**Interpretation.** **Tier 4 gene** for association with ASD.

Because *IGLL5* has been implicated in somatic clonal expansion and is a frequent target of B-cell somatic hypermutation, we additionally included a flag for **possible CES effects**, although direct evidence for clonal expansion in spermatogonia has not been established.

#### *KCNQ3*

**Description**. *KCNQ3* encodes Kv7.3, a voltage-gated potassium channel subunit that forms neuronal M-channels, most often with *KCNQ2*. These channels generate the M-current, a slowly activating, non-inactivating potassium current that regulates neuronal excitability and action-potential firing.

*De novo* variants observed in analyzed ASD cohorts:

| **Chromosome** | **Position (hg38)** | **ref** | **alt** | **recurrence** | **annotation** |
| --- | --- | --- | --- | --- | --- |
| 8 | 132180228 | G | A | 1 | missense |
| 8 | 132180245 | C | A | 1 | missense |
| 8 | 132180245 | C | T | 1 | missense |
| 8 | 132180246 | G | A | 1 | missense |
| 8 | 132180245 | C | T | 1 | missense |

**Clinical evidence**. *De novo* [putative] gain-of-function *KCNQ3* missense variants have been reported in individuals with ASD, developmental delay, absent or severely limited speech, and sleep-activated epileptiform discharges. Sands et al. described 11 individuals with *KCNQ3* missense variants affecting recurrent residues, including Arg227 and Arg230; all had global developmental delay and autistic features, and five had an ASD diagnosis (Sands et al., 2019).

**Model organism evidence**. *Kcnq3* knockout mice show neuronal hyperexcitability phenotypes. Loss of *KCNQ3* produces multifocal hypersynchronous activity in neonatal forebrain slices and hippocampal formation, consistent with a role in controlling network excitability (Hou et al., 2021). *KCNQ3*-deficient mice also show altered intrinsic excitability and reduced afterhyperpolarization currents in hippocampal neurons (Tzingounis et al., 2008; Varghese et al., 2021). These models support the epilepsy/excitability component of the phenotype, although they do not directly model the gain-of-function ASD-associated variants.

**Biological evidence**. *KCNQ3* contributes to neuronal M-current and limits repetitive firing. ASD/NDD-associated variants generally alter channel gating, often producing gain-of-function effects such as left-shifted voltage dependence of activation, increased current, or constitutive channel opening (Sands et al., 2019; Wu et al., 2025; Nappi et al., 2024). Variant-function studies support a genotype-function-phenotype relationship in which gain-of-function variants are associated with ASD/NDD, while loss-of-function variants are more classically associated with self-limited neonatal epilepsy (Wu et al., 2025). Additional mechanistic studies show that some NDD-associated variants disrupt voltage-sensor movement or voltage-sensor-to-pore coupling (Edmond et al., 2024).

**Interpretation**. Recurrent *de novo* missense variants in *KCNQ3* were observed in ASD cohorts. Published human evidence links *KCNQ3* gain-of-function variants to ASD, developmental delay, severe speech impairment, and sleep-activated epileptiform discharges. Model-organism and biological studies support the role of *KCNQ3* in neuronal excitability, M-current regulation, and epilepsy-related network activity. Therefore, we designated *KCNQ3* as a **Tier 1 gene for association with ASD**.

Because *KCNQ3* is listed as a high-confidence SFARI Gene score 1 gene, we included a **flag for prior statistical evidence** in the description of results.

#### *PBX1*

**Description.** *PBX1* encodes a TALE homeodomain transcription factor that interacts with HOX, MEIS, and PREP proteins to regulate developmental gene-expression programs. *PBX1* contributes to organogenesis, neuronal differentiation, cortical development, and neural progenitor proliferation.

***De novo* variants in published datasets.** *De novo* variants observed in analyzed ASD cohorts:

| **Chromosome** | **Position (hg38)** | **ref** | **alt** | **recurrence** | **cohort** | **annotation** |
| --- | --- | --- | --- | --- | --- | --- |
| 1 | 164563277 | GT | G | 1 | Fu2022 | frameshift indel |
| 1 | 164799739 | G | GA | 1 | Fu2022 | frameshift indel |
| 1 | 164799867 | C | T | 1 | Fu2022 | missense |
| 1 | 164799868 | G | A | 1 | Fu2022 | missense |
| 1 | 164821568 | C | T | 1 | Fu2022 | missense |
| 1 | 164846619 | A | T | 1 | Fu2022 | synonymous |
| 1 | 164799805 | G | C | 1 | MSSNG | missense |

**Clinical evidence.** Published clinical studies identify individuals with autism spectrum disorder carrying pathogenic heterozygous *PBX1* variants or deletions, frequently accompanied by additional manifestations consistent with *PBX1*-associated developmental disease.

Slavotinek et al. (2017) described eight individuals with *de novo* heterozygous *PBX1* sequence variants and a syndromic developmental phenotype involving intellectual disability, developmental delay, and variable renal, cardiac, craniofacial, and other congenital abnormalities. One individual had diagnosed autism and obsessive-compulsive disorder accompanied by severe developmental delay. Functional characterization demonstrated abnormal transcriptional activity for several patient-associated variants.

Alankarage et al. (2020) subsequently documented autism in a patient carrying the *de novo* p.Arg184Pro variant who had previously been included in the Slavotinek et al. series as an infant. The patient additionally presented with tetralogy of Fallot with absent pulmonary valve, hyperechogenic kidneys, craniofacial abnormalities, and clinodactyly. These accompanying features closely match the established *PBX1*-associated developmental phenotype. The two publications therefore provide information about the same patient rather than independent genetic observations; however, this individual is distinct from the patient with autism described in the original Slavotinek et al. report.

Additional clinical evidence comes from Le Tanno et al. (2017), who described two individuals with diagnosed ASD and chromosomal deletions encompassing *PBX1*. Patient 8 carried an approximately 0.3-Mb deletion encompassing only *PBX1* and exhibited bilateral renal hypoplasia, renal dysplasia, ectopic kidney, motor and speech delay, bilateral conductive hearing loss, dysplastic ears, cryptorchidism, and joint laxity. Patient 6 carried an approximately 0.9-Mb deletion encompassing *PBX1* and one additional gene, accompanied by bilateral renal hypodysplasia, severe renal impairment, motor and speech delay, cryptorchidism, and cardiac abnormalities. Both patients therefore exhibited autism in the context of systemic manifestations characteristic of *PBX1*-associated disease, although the multigene deletion in 6 prevents unambiguous gene-specific attribution. These cases were also summarized by Riedhammer et al. (2017) and do not represent additional independent observations.

Miyake et al. (2024) independently identified a *PBX1* variant considered disease-causing in a cohort of 405 individuals clinically diagnosed with ASD. The authors noted that *PBX1* was not established as an ASD-specific gene and that additional genetic factors might contribute to the phenotype. Nevertheless, this observation provides further evidence of ASD in an individual carrying a clinically significant *PBX1* variant. Detailed secondary phenotypes for this individual could not be verified.

More recently, Guerrera et al. (2026) reported a minimally verbal individual with diagnosed ASD carrying a heterozygous *PBX1* truncating variant, p.Gln41Ter. However, the same individual also carried a pathogenic *TBR1* truncating variant, p.Tyr632Ter. Because *TBR1* is independently associated with autism and severe speech impairment, this case provides limited *PBX1*-specific evidence..

**Model organism evidence.** Mouse studies demonstrate that *PBX1* regulates cortical development, including regional identity, neuronal differentiation, and cortical lamination (Golonzhka et al., 2015). However, these experiments primarily establish a developmental role for *PBX1*, and no convincing ASD-like behavioral phenotype was identified in an intact vertebrate model.

**Biological evidence.** *PBX1* regulates developmental transcriptional programs through interactions with HOX, MEIS, and other transcriptional cofactors. Patient-associated variants can impair transcriptional activation, nuclear localization, or protein interactions, supporting functional consequences of heterozygous *PBX1* disruption (Slavotinek et al., 2017; Alankarage et al., 2020).

**Interpretation.** Published clinical studies identify multiple individuals with autism spectrum disorder carrying heterozygous *PBX1* sequence variants or deletions, including patients with accompanying renal, cardiac, craniofacial, auditory, and developmental abnormalities characteristic of *PBX1*-associated disease. Although autism is variably expressed in *PBX1*-associated disease and some reported cases are complicated by multigene deletions or additional molecular diagnoses, the available human clinical evidence supports designation of *PBX1* as a **Tier 1 gene** for association with ASD.

#### *POLE3*

**Description.** *POLE3*, also known as *CHRAC17*, encodes the third subunit of DNA polymerase epsilon, which participates in leading-strand DNA replication. Together with *POLE4*, *POLE3* forms a histone H3–H4 chaperone complex involved in replication-coupled nucleosome assembly and the inheritance of parental histones during cell division (Bellelli et al., 2018; Wen et al., 2023).

***De novo* variants in published datasets.** *De novo* variants observed in analyzed ASD cohorts:

| **Chromosome** | **Position (hg38)** | **ref** | **alt** | **recurrence** | **cohort** | **annotation** |
| --- | --- | --- | --- | --- | --- | --- |
| 9 | 113409639 | A | C | 2 | Fu2022 | missense |

**Clinical evidence.** No published clinical case reports or case series were identified establishing an association between germline *POLE3* sequence variants and ASD or autistic features.

**Model organism evidence.** Mouse experiments demonstrate that complete loss of *Pole3* causes severe developmental abnormalities. Siamishi et al. (2020) reported that homozygous *Pole3*-null embryos exhibit growth retardation, cranial abnormalities, skeletal defects, and embryonic lethality around E16.5. Mouse Genome Informatics classifies the cranial findings under abnormal brain development. However, these observations concern severe embryonic defects and do not establish a neurological or behavioral phenotype specifically relevant to ASD. Viable mouse models carrying hypomorphic or neomorphic *Pole3* alleles primarily exhibit abnormalities in B- and T-lymphocyte development (Siamishi et al., 2020). No convincing ASD-relevant behavioral phenotype in an intact vertebrate model was identified.

**Biological evidence.** *POLE3* has experimentally demonstrated roles in maintaining chromatin integrity and regulating neural differentiation. Bellelli et al. (2018) demonstrated that the *POLE3*–*POLE4* complex functions as a histone H3–H4 chaperone, promoting nucleosome assembly during DNA replication and contributing to the retention of parental histones at replication forks.

More directly relevant to neurodevelopment, Wen et al. (2023) demonstrated that *Pole3* deletion impairs neural lineage differentiation in mouse embryonic stem cells. Following differentiation into neural progenitor cells, *Pole3*-deficient cultures exhibited reduced numbers of Nestin-positive cells and increased retention of the pluripotency marker *OCT4*. Even after prolonged differentiation, many mutant cells failed to acquire the expected neural progenitor phenotype. These findings link *POLE3*-dependent parental histone inheritance to neural lineage specification and provide direct experimental evidence for a role in neurodevelopmentally relevant cellular processes.

**Interpretation.** Experimental studies demonstrate that *POLE3* regulates replication-associated chromatin maintenance and that its loss impairs neural progenitor differentiation. These findings provide biologically relevant evidence supporting a potential neurodevelopmental mechanism. In the absence of sufficient clinical or ASD-relevant vertebrate model-organism evidence for a higher tier, we designated *POLE3* as a **Tier 3 gene** for association with ASD.

#### *RAB17*

**Description**. *RAB17* encodes a Rab-family small GTPase involved in endosomal recycling and vesicular trafficking.

*De novo* variants observed in analyzed ASD cohorts:

| **Chromosome** | **Position (hg38)** | **ref** | **alt** | **recurrence** | **annotation** |
| --- | --- | --- | --- | --- | --- |
| 2 | 237575124 | T | G | 3 | missense |

**Clinical evidence**. No ASD/NDD clinical evidence identified.

**Model organism evidence**. No ASD-relevant model-organism evidence identified.

**Biological evidence**. *RAB17* regulates endosomal trafficking and recycling-endosome dynamics. The most relevant neuronal evidence comes from cultured mouse hippocampal neurons, where *Rab17* localizes to dendritic growth cones, dendritic shafts, filopodia, and mature spines, and *Rab17* knockdown reduces dendritic growth, branching, and spine number (Mori et al., 2012).

**Interpretation**. The available support is limited to biological plausibility through dendritic trafficking, dendritic morphogenesis, and postsynaptic development in cultured hippocampal neurons. These findings support designation of *RAB17* as a **Tier 3 gene for association with ASD**.

#### *SATB2*

**Description**. *SATB2* encodes a chromatin organizer and transcription factor that regulates higher-order chromatin architecture and gene expression during development. *SATB2* is important for cortical neuron identity, craniofacial development, speech/language development, and skeletal or dental phenotypes.

*De novo* variants observed in analyzed ASD cohorts:

| **Chromosome** | **Position (hg38)** | **ref** | **alt** | **recurrence** | **annotation** |
| --- | --- | --- | --- | --- | --- |
| 2 | 199349027 | G | A | 1 | loss-of-function |
| 2 | 199349175 | T | C | 1 | loss-of-function |
| 2 | 199348708 | C | T | 1 | missense |
| 2 | 199380374 | G | A | 1 | missense |
| 2 | 199328763 | T | C | 1 | missense |
| 2 | 199328889 | G | C | 1 | missense |
| 2 | 199328786 | T | G | 1 | missense |
| 2 | 199328798 | C | T | 1 | missense |

**Clinical evidence**. Heterozygous *SATB2* variants cause *SATB2*-associated syndrome, an autosomal dominant neurodevelopmental disorder. Reported features include developmental delay or intellectual disability, severe speech delay or absent speech, dental anomalies, palatal abnormalities, craniofacial features, behavioral abnormalities, epilepsy or EEG abnormalities, and skeletal findings. ASD or autistic features are sometimes reported in *SATB2*-associated syndrome (Zarate et al., 2019; Zarate et al., 2021; Lewis et al., 2020; Zarate et al., 2023).

**Model organism evidence**. *Satb2* loss in mouse cortex and hippocampus causes hyperactivity, increased impulsivity, abnormal social novelty responses, and impaired spatial learning and memory (Zhang et al., 2019). Additional mouse studies show roles for *Satb2* in cortical regionalization, corticospinal neuron development, connectivity, and craniofacial morphogenesis (Zhang et al., 2020; Díaz-Alonso et al., 2012; Fish et al., 2011). Zebrafish and *Xenopus* studies support conserved developmental roles in early embryogenesis and jaw or craniofacial development (Ahn et al., 2010; Fish et al., 2011).

**Biological evidence**. *SATB2* regulates chromatin organization and transcriptional programs in cortical neurons. Human brain ChIP-seq and functional studies support *SATB2* binding at neuronal regulatory regions and involvement in neuron-specific gene-expression programs (Loupe et al., 2024). *SATB2* also regulates cortical pyramidal neuron spacing and self-avoidance through EphA7 (He et al., 2022), and its protein expression is tightly controlled during neocortical neurogenesis (Harnett et al., 2022; Borisova et al., 2024).

**Interpretation**. Published human evidence establishes *SATB2* as a syndromic neurodevelopmental disorder gene, with ASD or autistic features present in a subset of reported individuals. Model organism studies support roles for *Satb2* in social behavior, learning, memory, cortical development, connectivity, and craniofacial morphogenesis. Therefore, we designated *SATB2* as a **Tier 1 gene for association with ASD**.

Because *SATB2* is listed as a high-confidence SFARI Gene score 1 gene, we included a **flag for prior statistical evidence** in the description of results.

#### *SMO*

**Description.** *SMO* encodes Smoothened, a seven-transmembrane signaling protein that transduces Hedgehog signaling downstream of *PTCH1*. In response to Sonic Hedgehog (*SHH*), *SMO* accumulates in the primary cilium and promotes GLI-dependent transcription. *SMO* regulates embryonic patterning, neural progenitor proliferation, neuronal differentiation, and postnatal neuronal function.

***De novo* variants in published datasets.** *De novo* variants observed in analyzed ASD cohorts:

| **Chromosome** | **Position (hg38)** | **ref** | **alt** | **recurrence** | **cohort** | **annotation** |
| --- | --- | --- | --- | --- | --- | --- |
| 7 | 129206156 | T | G | 2 | Fu2022 | missense |
| 7 | 129206159 | G | T | 1 | Fu2022 | missense |
| 7 | 129211103 | C | T | 1 | MSSNG | synonymous |

**Clinical evidence.** No published clinical case reports or case series establishing an association between heterozygous germline *SMO* variants and autism spectrum disorder or autistic features were identified. However, *SMO* is an established developmental-disease gene associated with neurological and congenital abnormalities through distinct molecular mechanisms.

Le et al. (2020) described seven individuals from five unrelated families carrying biallelic *SMO* loss-of-function variants. Affected individuals exhibited developmental abnormalities involving multiple organs, including hypothalamic hamartoma, microcephaly, congenital heart defects, postaxial polydactyly, skeletal abnormalities, and intestinal aganglionosis. Functional studies in patient-derived cells demonstrated impaired Hedgehog signal transduction and abnormal trafficking of signaling proteins within primary cilia. These observations establish a recessive *SMO*-associated developmental disorder but do not provide direct evidence for an ASD association involving heterozygous variants.

Separately, Twigg et al. (2016) identified a recurrent postzygotic mosaic activating variant, *SMO* p.Leu412Phe, in eight individuals with Curry–Jones syndrome. The disorder is characterized by abnormalities including cerebral malformations, developmental delay, craniosynostosis, polydactyly, cutaneous abnormalities, and intestinal malformations. Although some affected individuals exhibited neurological abnormalities, autism or autistic features were not established as a characteristic manifestation. Furthermore, the somatic mosaic gain-of-function mechanism differs from the heterozygous de novo germline variants identified in the analyzed ASD cohorts.

**Model organism evidence.** Experimental disruption of *Smo* in vertebrate models demonstrates essential roles in neural development and function, but the available studies do not establish a sufficiently specific ASD-like behavioral phenotype.

Conditional deletion of *Smo* in mouse neural stem cells reduces neurogenesis in the subventricular and hippocampal subgranular zones and accelerates age-related depletion of neural progenitors. These mice also exhibit increased anxiety- and depression-like behaviors, while general locomotor activity and spatial learning remain largely preserved (Wang et al., 2022). Although these findings demonstrate behavioral consequences of *Smo* deficiency, the reported abnormalities do not directly model the core social-communication or repetitive behavioral features of ASD.

Additional experiments demonstrate that *Smo* contributes to cortical development. Conditional *Smo* disruption in embryonic mouse cortical progenitors alters intermediate progenitor proliferation and the production of superficial-layer neurons (Komada et al., 2013). However, these developmental phenotypes do not establish ASD-specific behavioral abnormalities.

Rahi et al. (2021) reported that treatment with purmorphamine, an agonist of Smoothened signaling, improved learning, locomotor, neuroinflammatory, and biochemical abnormalities in rats subjected to intracerebroventricular propionic acid administration, an experimental model proposed to reproduce aspects of autism. However, the experiment involved pharmacological activation of the pathway rather than genetic disruption of *Smo*, and the behavioral measurements did not directly establish effects on core ASD phenotypes. These findings were therefore considered supporting biological evidence rather than sufficient ASD-specific Tier 2 evidence.

**Biological evidence.** *SMO* is a central transducer of the Sonic Hedgehog signaling pathway, which regulates neural progenitor proliferation, neuronal differentiation, and regional patterning of the developing central nervous system.

More specifically, Delmotte et al. (2020) demonstrated that manipulation of *Smo* signaling in developing rat somatosensory cortex alters the developmental shift of GABAergic transmission from depolarizing to hyperpolarizing. Constitutive *Smo* activation accelerated this transition, while inhibition of *Smo* signaling delayed it by disrupting *KCC2*-dependent chloride homeostasis. These findings establish a direct role for *SMO* in the maturation of cortical inhibitory neurotransmission, a biological process relevant to neurodevelopmental disorders including ASD.

Le et al. (2025) further demonstrated that astrocyte-specific *Smo* disruption impairs activity-dependent structural synaptic plasticity in mouse somatosensory cortex. Smoothened-mediated signaling regulates astrocytic responses to neuronal activity and contributes to experience-dependent changes in dendritic spine density. Together, these experiments establish roles for *SMO* in the maturation and plasticity of neural circuits.

**Interpretation.** Recurrent *de novo* missense variants in *SMO* were observed in the analyzed ASD cohorts. Although *SMO* is an established developmental-disease gene, the available human clinical evidence primarily concerns biallelic loss-of-function variants and postzygotic mosaic activating variants associated with syndromic congenital abnormalities, rather than heterozygous germline variants associated with autism. Vertebrate experiments demonstrate effects on neurogenesis and anxiety-related behavior but do not establish convincing ASD-specific behavioral abnormalities. However, experimental studies provide direct evidence that *SMO* regulates cortical inhibitory neurotransmission, neural development, and experience-dependent synaptic plasticity. In the absence of sufficient ASD-specific clinical or vertebrate behavioral evidence for a higher tier, these findings support designation of *SMO* as a **Tier 3 gene** for association with ASD.

#### *TCF4*

**Description.** *TCF4* encodes transcription factor 4, also known as *E2-2*, a basic helix-loop-helix transcription factor that regulates gene expression through binding to E-box DNA motifs. *TCF4* participates in neuronal differentiation, neural circuit development, synaptic plasticity, and transcriptional regulation. Heterozygous pathogenic variants in *TCF4* cause Pitt–Hopkins syndrome, an autosomal dominant neurodevelopmental disorder characterized by severe developmental delay, intellectual disability, speech impairment, characteristic facial features, and variable neurological and behavioral abnormalities.

***De novo* variants in published datasets.** *De novo* variants observed in analyzed ASD cohorts:

| **Chromosome** | **Position (hg38)** | **ref** | **alt** | **recurrence** | **cohort** | **annotation** |
| --- | --- | --- | --- | --- | --- | --- |
| 18 | 55228307 | AC | A | 1 | Fu2022 | frameshift indel |
| 18 | 55228363 | T | C | 1 | Fu2022 | loss-of-function |
| 18 | 55228885 | G | A | 1 | Fu2022 | missense |
| 18 | 55229000 | G | A | 1 | Fu2022 | loss-of-function |
| 18 | 55228987 | C | T | 1 | MSSNG | missense |
| 18 | 55635711 | G | A | 1 | MSSNG | unclassified |

**Clinical evidence.** Heterozygous pathogenic *TCF4* variants are established causes of Pitt–Hopkins syndrome, a syndromic neurodevelopmental disorder frequently accompanied by autism or autistic behavioral features. Multiple independent clinical studies have specifically documented abnormalities in social communication, repetitive behavior, and autism diagnoses among individuals with molecularly confirmed *TCF4*-associated disease.

Zhao et al. (2024a) described 47 Chinese pediatric patients with molecularly confirmed Pitt–Hopkins syndrome. Among the subset formally evaluated for autism, 10 of 15 individuals (67%; Table 3) met criteria for ASD, assessed using the Autism Behavior Checklist and Childhood Autism Rating Scale. The broader cohort exhibited severe developmental delay or intellectual disability, absent or markedly restricted speech, stereotypic hand movements, characteristic facial abnormalities, and variable neurological manifestations. Most pathogenic variants were de novo, and the cohort included truncating, splice-site, missense, frameshift, and deletion alleles.

Earlier, Van Balkom et al. (2012) performed detailed psychiatric and neuropsychological assessments of 10 individuals with molecularly confirmed Pitt–Hopkins syndrome. All participants exhibited severe intellectual disability, substantial communication impairment, and frequent repetitive behaviors. Nine repeatedly manipulated objects or toys in a stereotyped manner, and all exhibited repetitive hand or finger movements. Eight individuals underwent the Autism Diagnostic Interview–Revised, with all eight meeting the instrument's thresholds for social and communication abnormalities. The authors concluded that the behavioral phenotype included clinically significant autism-associated features beyond those expected from cognitive impairment alone. However, they cautioned that the profound intellectual disability in their cohort complicated interpretation of standardized ASD instruments.

Watkins et al. (2019) independently characterized autism-associated behaviors in 24 individuals with Pitt–Hopkins syndrome, documenting abnormalities involving repetitive behavior, sensory processing, and behavioral regulation. These findings further support a reproducible autism-related behavioral phenotype associated with *TCF4* disruption.

Together, these clinical studies establish that ASD diagnoses and autistic behavioral features occur repeatedly in individuals with pathogenic heterozygous *TCF4* variants, generally accompanied by other manifestations characteristic of Pitt–Hopkins syndrome. The evidence therefore supports an association with syndromic ASD, although autism is not necessarily present in all affected individuals.

**Model organism evidence.** Kennedy et al. (2016) demonstrated that heterozygous *Tcf4*-deficient mice exhibit impaired social interaction, reduced ultrasonic vocalization, hyperactivity, impaired sensorimotor gating, and abnormalities in learning and memory. In a three-chamber social interaction assay, mutant mice exhibited reduced preference for interaction with an unfamiliar mouse, consistent with altered social behavior.

Thaxton et al. (2018) examined four mouse models carrying heterozygous *Tcf4* disruptions, including a knock-in model of a recurrent human pathogenic variant. The models consistently exhibited microcephaly, hyperactivity, altered anxiety-related behavior, impaired spatial learning, and abnormalities in hippocampal synaptic plasticity. However, the tested models generally retained normal social preference in the three-chamber assay, indicating that social behavioral abnormalities are not equally penetrant across *Tcf4* mutant lines.

Additional evidence comes from Dennys et al. (2024), who demonstrated that *Tcf4* heterozygous mice exhibit abnormal social preference and increased grooming behavior. Genetic enhancement of *MeCP2* expression ameliorated several behavioral abnormalities, while *MeCP2* gene delivery improved additional neurological and cellular phenotypes. These studies establish behavioral consequences of *Tcf4* haploinsufficiency relevant to ASD, although specific phenotypes vary between experimental models.

**Biological evidence.** *TCF4* regulates transcriptional programs essential for neuronal development and function. Pathogenic *TCF4* variants can disrupt DNA binding, transcriptional activation, and interactions with other basic helix-loop-helix transcription factors, including *ASCL1* and *NEUROD2*. Functional characterization has demonstrated impaired transcriptional activity for disease-associated missense variants, supporting haploinsufficiency and, for selected variants, additional dominant-negative mechanisms (Zweier et al., 2007; Sepp et al., 2012).

Kennedy et al. (2016) demonstrated that *Tcf4* haploinsufficiency alters hippocampal transcriptional regulation, DNA methylation, histone acetylation, and synaptic plasticity. These molecular abnormalities were associated with deficits in learning, memory, and social behavior.

Dennys et al. (2024) further demonstrated that patient-derived neural progenitor cells and astrocytes exhibit abnormalities in differentiation and cellular function, including altered *MeCP2* expression and impaired support of neuronal survival and morphology. Rescue experiments in cellular and mouse models provide additional evidence linking *TCF4* dysfunction to altered neurodevelopmental processes.

**Interpretation.** Multiple independent clinical studies document autism diagnoses and autistic behavioral features in individuals carrying pathogenic heterozygous *TCF4* variants, generally accompanied by the recognizable developmental and neurological manifestations of Pitt–Hopkins syndrome. In addition, mouse models demonstrate abnormalities in social interaction, communication-related vocalizations, repetitive behavior, and learning, although some phenotypes vary across experimental lines. Molecular studies establish pathogenic effects of *TCF4* variants on transcriptional regulation and neural development. The strong and independently replicated human clinical evidence supports designation of *TCF4* as a **Tier 1 gene** for association with ASD.

#### *TMEM184C*

**Description.** *TMEM184C*, also known as *TMEM34*, encodes an evolutionarily conserved seven-transmembrane protein with structural and functional similarities to G protein-coupled receptors. *TMEM184C* regulates intracellular vesicle trafficking, autophagy, and intercellular organelle exchange (Lee et al., 2026).

***De novo* variants in published datasets.** *De novo* variants observed in analyzed ASD cohorts:

| **Chromosome** | **Position (hg38)** | **ref** | **alt** | **recurrence** | **cohort** | **annotation** |
| --- | --- | --- | --- | --- | --- | --- |
| 4 | 147629605 | T | G | 2 | Fu2022 | missense |
| 4 | 147632960 | G | A | 1 | Fu2022 | synonymous |

**Clinical evidence.** No published clinical case reports or case series establishing an association between heterozygous germline *TMEM184C* variants and autism spectrum disorder or autistic features were identified. Although the related gene *TMEM184B* has been implicated in a neurodevelopmental disorder involving developmental delay, microcephaly, seizures, and corpus callosum abnormalities, these observations do not establish a *TMEM184C*-specific gene–disease association (Chapman et al., 2025).

**Model organism evidence.** Targeted *Tmem184c* mouse alleles have been generated, but no sufficiently characterized neurological or ASD-relevant behavioral phenotype was identified.

**Biological evidence.** CRISPR-mediated *TMEM184C* knockdown disrupted cellular projections, caused abnormal lysosomal organization, and impaired cellular morphology. The authors further demonstrated that *TMEM184C*-mediated intercellular connections and vesicle exchange occur in multiple cell types, including astrocytes, supporting the potential relevance of this mechanism to nervous-system function. The protein's effects on vesicular trafficking and intercellular connectivity depend on its C-terminal region and interactions with GPCR-associated regulatory machinery, including β-arrestins and GPCR kinases.

**Interpretation.** Recent experimental studies establish roles for *TMEM184C* in autophagy, vesicle trafficking, and intercellular organelle exchange, including processes involving astrocytes. These functions provide biological plausibility for an association with altered neural development or function, although their direct relevance to ASD remains unestablished. In the absence of sufficient clinical or vertebrate model-organism evidence for a higher tier, we designated *TMEM184C* as a **Tier 3 gene** for association with ASD.

#### *UBR5*

**Description.** *UBR5* encodes ubiquitin protein ligase E3 component N-recognin 5, a HECT-domain E3 ubiquitin ligase involved in protein ubiquitination, proteostasis, transcriptional regulation, and cellular development. Heterozygous pathogenic *UBR5* variants have recently been associated with an autosomal dominant neurodevelopmental disorder characterized by developmental delay, autism, intellectual disability, and variable additional neurological manifestations (Sabeh et al., 2025).

***De novo* variants in published datasets.** *De novo* variants observed in analyzed ASD cohorts:

| **Chromosome** | **Position (hg38)** | **ref** | **alt** | **recurrence** | **cohort** | **annotation** |
| --- | --- | --- | --- | --- | --- | --- |
| 8 | 102269003 | T | C | 1 | Fu2022 | missense |
| 8 | 102272675 | CTG | C | 2 | Fu2022 | frameshift indel |
| 8 | 102275577 | A | AT | 1 | Fu2022 | frameshift indel |
| 8 | 102286549 | T | C | 1 | Fu2022 | missense |
| 8 | 102295213 | T | G | 1 | Fu2022 | missense |
| 8 | 102345528 | GGA | G | 1 | Fu2022 | frameshift indel |
| 8 | 102360623 | T | C | 1 | Fu2022 | missense |
| 8 | 102287474 | C | G | 1 | MSSNG | missense |
| 8 | 102288168 | C | T | 1 | MSSNG | synonymous |
| 8 | 102293743 | ACAAT | A | 1 | MSSNG | frameshift indel |
| 8 | 102311324 | G | C | 1 | MSSNG | missense |

**Clinical evidence.** Sabeh et al. (2025) described 29 individuals from unrelated families carrying rare *UBR5* variants, including 28 individuals with monoallelic variants, most of which arose *de novo*. The reported clinical phenotype included autistic features in 16 of 26 individuals with available information (62%), developmental delay in 26/28 (93%), intellectual disability in 14/25 (56%), and epilepsy in 7/26 (27%). Additional manifestations included movement disorders, ADHD, hypotonia, microcephaly, cardiac or genital abnormalities, and variable dysmorphic features.The study documented patients with diagnosed autism and different accompanying neurodevelopmental phenotypes. One individual carrying an inherited p.Phe1917Leu variant was diagnosed with autism at age 12 without intellectual disability or significant early developmental delay, but exhibited catatonic episodes and movement abnormalities. His mother, who carried the same variant, had dystonia, chorea, cognitive decline, and seizure-like episodes. Another patient inherited a frameshift variant from a clinically unaffected mother with somatic mosaicism and presented with ASD, intellectual disability, and ADHD. These observations support a broad clinical spectrum in which autism can occur with or without substantial cognitive impairment.

Functional experiments demonstrated reduced autoubiquitination activity or altered subcellular localization for several patient-associated *UBR5* variants, supporting deleterious effects on protein function. The authors proposed reduced *UBR5* function as a principal disease mechanism.

Reuter et al. (2025) subsequently provided detailed phenotypic characterization of three unrelated individuals carrying de novo predicted loss-of-function *UBR5* variants, all of whom had diagnosed ASD and intellectual disability. One individual exhibited severe language delay and impaired adaptive functioning without epilepsy or structural brain abnormalities. Another had autism characterized by impaired social communication and repetitive behaviors, documented using ADOS and ADI-R assessments, accompanied by macrocephaly and abnormal brain MRI findings. The third had ASD established by standardized behavioral assessment, together with ADHD, sensory processing abnormalities, and developmental difficulties. No additional pathogenic or likely pathogenic variants in established neurodevelopmental disease genes were identified in these three patients.

*However, all three individuals were recruited from the MSSNG collection, which contributes to the discovery datasets analyzed in the present study. Their observations therefore provide detailed phenotype-level support but were not considered an independent genetic replication cohort. Likewise, previously reported variants from overlapping ASD sequencing datasets were not counted as independent evidence.*

Together, the clinically characterized cases from Sabeh et al. (2025) establish that autism and autistic features are frequent manifestations of heterozygous *UBR5*-associated neurodevelopmental disease.

**Model organism evidence.** Homozygous disruption of *Ubr5* in mice causes embryonic lethality, primarily associated with defective yolk sac vascularization and chorioallantoic fusion. Heterozygous mice were reported to survive without major overt developmental abnormalities (Saunders et al., 2004).

Sabeh et al. (2025) generated *ubr-5* knockout *Caenorhabditis elegans* and demonstrated reduced locomotor activity compared with wild-type animals, supporting a role in nervous-system or neuromuscular function. However, this is a nonvertebrate model and the reported phenotype does not specifically reproduce core ASD-associated behavioral abnormalities.

No convincing vertebrate model-organism phenotype involving ASD-relevant alterations in social interaction, communication, or repetitive behavior was identified.

**Biological evidence.** *UBR5* is a HECT-domain E3 ubiquitin ligase that regulates protein ubiquitination and turnover, transcriptional processes, and cellular homeostasis. Ubiquitin-mediated regulation of protein abundance is important for neuronal development, synaptic maintenance, and plasticity, providing a biologically plausible connection to neurodevelopmental disorders.

Sabeh et al. (2025) investigated the functional consequences of several patient-associated *UBR5* variants using in vitro autoubiquitination assays and subcellular localization experiments. Multiple variants exhibited reduced ubiquitination activity, while selected variants showed abnormal localization from the nucleus to the cytoplasm. These findings demonstrate that disease-associated variants can disrupt *UBR5* function and support a loss-of-function disease mechanism.

Additional biological evidence implicates *UBR5* in Notch signaling, regulation of developmental gene expression, and maintenance of cellular proliferation and pluripotency. However, the precise molecular mechanisms connecting *UBR5* dysfunction to autism-related neural circuit abnormalities remain incompletely characterized.

**Interpretation.** Published clinical evidence identifies multiple individuals with heterozygous *UBR5* variants and autism or autistic features, including 16 of 26 individuals with reported autistic features in the Sabeh et al. (2025) cohort. Diagnosed autism occurs both in patients with broader developmental impairment and in individuals without intellectual disability. Functional studies demonstrate deleterious effects of patient-associated variants on *UBR5* ubiquitination activity or subcellular localization, providing molecular support for the gene–disease association. Although ASD-specific vertebrate behavioral evidence remains limited, the substantial direct human clinical evidence supports designation of *UBR5* as a **Tier 1 gene** for association with ASD.

#### *VEZF1*

**Description.** *VEZF1*, also known as *ZNF161* or *DB1*, encodes vascular endothelial zinc finger protein 1, a C2H2-type zinc finger transcription factor involved in transcriptional regulation, DNA methylation, and embryonic vascular development. *VEZF1* regulates gene-expression programs associated with endothelial differentiation, angiogenesis, and cellular development (Kuhnert et al., 2005; Gowher et al., 2008).

***De novo* variants in published datasets.** *De novo* variants observed in analyzed ASD cohorts:

| **Chromosome** | **Position (hg38)** | **ref** | **alt** | **recurrence** | **cohort** | **annotation** |
| --- | --- | --- | --- | --- | --- | --- |
| 17 | 57980656 | T | G | 2 | Fu2022 | missense |
| 17 | 57982801 | T | G | 1 | Fu2022 | missense |

**Clinical evidence.** Independent clinical evidence establishing a *VEZF1*-specific association with autism spectrum disorder remains limited. Natividad Avila et al. (2026) reported two de novo occurrences of the recurrent *VEZF1* missense variant p.His308Pro in individuals with ASD. However, this study included both newly ascertained GALA participants and reanalyzed data from Fu et al. (2022). The provenance of the two *VEZF1* carriers and their individual-level secondary phenotypes could not be verified, preventing their classification as independent clinical replication of the present analysis.

**Model organism evidence.** *Vezf1* knockout mice exhibit severe developmental abnormalities predominantly affecting the vascular and lymphatic systems. Homozygous deletion causes embryonic lethality associated with impaired angiogenic remodeling, defective vascular integrity, and hemorrhage. Heterozygous mice exhibit incompletely penetrant lymphatic hypervascularization, edema, and hemorrhaging, supporting a dosage-sensitive role in vascular development (Kuhnert et al., 2005).

Additional zebrafish experiments demonstrate that *Vezf1* contributes to cardiac development and myocardial adaptation (Paavola et al., 2020). However, these studies do not establish neurological or ASD-relevant behavioral phenotypes. No convincing vertebrate model showing altered sociability, communication, or repetitive behavior following *VEZF1* disruption was identified.

**Biological evidence.** *VEZF1* is a transcriptional regulator involved in developmental gene expression and epigenetic regulation. Gowher et al. (2008) demonstrated that *Vezf1* deletion in mouse embryonic stem cells reduces expression of *Dnmt3b* and produces widespread abnormalities in genomic DNA methylation, including changes affecting repetitive elements, imprinted loci, and CpG islands. These findings establish a role in epigenetic regulation, a biological process relevant to neurodevelopment.

More directly, Wang et al. (2026) experimentally characterized the ASD-associated *VEZF1* p.Gln209Pro variant using affinity purification–mass spectrometry to assess protein-interaction changes. The variant altered interactions with *ANKHD1* and *ANKRD17* compared with wild-type *VEZF1*. This provides variant-specific functional evidence that an ASD-associated missense substitution can perturb *VEZF1* protein interactions. However, the study did not establish that *VEZF1* dysfunction causes abnormalities in neuronal differentiation, neural circuit activity, or ASD-associated behavior.

**Interpretation.** Although ASD-associated *VEZF1* variants have been reported and functional experiments demonstrate altered protein interactions for a patient-associated variant, the available clinical evidence could not be established as independent of overlapping discovery datasets. Vertebrate models primarily demonstrate vascular and cardiac developmental abnormalities without sufficiently specific ASD-related behavioral phenotypes. Nevertheless, experimental studies support roles for *VEZF1* in transcriptional regulation, DNA methylation, and protein interactions, providing biological plausibility for a neurodevelopmental association. In the absence of sufficiently independent clinical or ASD-relevant vertebrate behavioral evidence, these findings support designation of *VEZF1* as a **Tier 3 gene** for association with ASD.

### Candidate associations with ASD (NDD-guided independent filtering)

#### *SPAST*

**Description.** *SPAST* encodes spastin, a microtubule-severing ATPase involved in axonal maintenance, intracellular trafficking, and synaptic organization. Heterozygous pathogenic variants cause autosomal dominant hereditary spastic paraplegia type 4 (*SPG4*), with more severe early-onset presentations occasionally involving neurodevelopmental and behavioral abnormalities. Here, we evaluate the evidence supporting expansion of the *SPAST*-associated phenotype to autism spectrum disorder (ASD).

**Clinical evidence.** Several published reports document ASD in individuals with pathogenic *SPAST* variants, supporting expansion of the established *SPAST*-associated disease spectrum beyond its characteristic motor phenotype.

Chelban et al. (2017) examined 118 individuals carrying pathogenic *SPAST* variants and identified a substantial burden of psychiatric comorbidities, including ASD in three patients. Psychiatric manifestations were particularly associated with truncating variants. Although these cases lacked systematic ASD-specific phenotyping, they provide direct clinical evidence that autistic presentations occur in individuals with *SPAST*-related disease.

Matthews et al. (2017) reported a patient with severe spastic paraplegia, autism, and a de novo mosaic *SPAST* mutation. However, the individual also carried a 1q21.1 duplication associated with neurodevelopmental abnormalities, making the contribution of *SPAST* to the autistic phenotype uncertain.

More recently, Quaranta et al. (2025) reported a four-year-old child carrying two de novo heterozygous *SPAST* missense variants in cis, p.Asp444Tyr and p.Ser445Cys. The patient presented with global developmental delay and severe ASD, including impaired reciprocal social interaction, stereotypies, and restricted and repetitive behaviors. ASD was diagnosed using standardized neuropsychological assessments and DSM-5-TR criteria. Importantly, the autistic and developmental manifestations preceded the appearance of characteristic pyramidal signs. No additional likely pathogenic variants or relevant genomic imbalances were identified through the reported genetic investigations.

Together with previous reports, Quaranta et al. (2025) identified five individuals with *SPAST* variants and ASD. Although phenotypic characterization was variable and at least one case had a plausible alternative genetic explanation, these observations support ASD as an uncommon component of the *SPAST*-associated phenotypic spectrum.

**Model organism evidence.** Experimental studies demonstrate that *SPAST* disruption affects neuronal functions relevant to neurodevelopmental disorders. *Spast*-deficient mice exhibit impaired neuronal microtubule dynamics, altered synaptic organization, reduced dendritic spine density, and deficits in working and associative memory (Lopes et al., 2020). Additional studies demonstrate abnormalities in neural stem cell proliferation and differentiation following *Spast* disruption (Jeong et al., 2019). However, these experiments do not establish a specific ASD-like behavioral phenotype.

**Biological evidence.** Spastin regulates microtubule severing, axonal transport, neurite development, and synaptic connectivity. Loss of spastin disrupts microtubule-dependent transport and synaptic maintenance, processes important for normal neuronal circuit formation and plasticity. These functions provide biological plausibility for neurodevelopmental and behavioral abnormalities beyond the established corticospinal motor phenotype.

**Interpretation.** *SPAST* is an established neurogenetic disease gene whose phenotypic spectrum has traditionally been dominated by hereditary spastic paraplegia. Published clinical reports identify ASD in several individuals carrying pathogenic *SPAST* variants, including a recent case with formally diagnosed severe ASD preceding the characteristic motor manifestations. Although the available clinical evidence is limited by small numbers, variable phenotyping, and occasional potentially confounding genetic findings, it supports ASD as a recurrent secondary phenotype in *SPAST*-related disease. Additional experimental evidence establishes roles for *SPAST* in synaptic organization and neuronal connectivity. Therefore, we designated ***SPAST* as a Tier 1 gene for association with ASD**.

**Prior statistical evidence.** *SPAST* was previously implicated in systematic ASD genetic studies and is designated a high-confidence ASD risk gene (score 1) by SFARI Gene. Prior de novo loss-of-function observations and TADA-based enrichment provide additional statistical support, recorded separately from the clinical evidence tier.

#### *SOX11*

**Description**. *SOX11* encodes a SoxC-family transcription factor involved in neuronal differentiation, survival, and developmental gene regulation.

*De novo* variants observed in analyzed ASD cohorts:

| **Chromosome** | **Position (hg38)** | **ref** | **alt** | **recurrence** | **annotation** |
| --- | --- | --- | --- | --- | --- |
| 2 | 5692880 | G | T | 1 | missense |
| 2 | 5692949 | C | G | 1 | missense |
| 2 | 5692897 | G | C | 1 | missense |
| 2 | 5693020 | G | C | 1 | missense |

**Clinical evidence**. Heterozygous *SOX11* variants cause a Coffin-Siris-like neurodevelopmental syndrome. Reported features include developmental delay or intellectual disability, hypotonia, coarse facial features, fifth-fingernail or distal-phalangeal hypoplasia, microcephaly in some individuals, hearing impairment, and other congenital or endocrine features. Autistic traits have been reported in *SOX11*-related disorder patients; a behavioral study of 21 individuals reported clinically relevant autistic traits in most participants, although formal ASD diagnoses are not consistently reported across the literature (Al-Jawahiri et al., 2023; Sun et al., 2025; Vasko et al., 2021).

**Model organism evidence**. *Sox11* mouse models support roles in neuronal differentiation, hippocampal function, cortical connectivity, and behavior. Conditional *Sox11* disruption impairs neuronal differentiation in adult hippocampal neurogenesis and alters dentate-gyrus neuronal excitability (Mu et al., 2012; von Wittgenstein et al., 2020). Postnatal manipulation of *Sox11* in cortical neurons disrupts sensorimotor connectivity and selective exploratory behaviors (Klingler et al., 2021). Zebrafish and Xenopus studies support conserved roles in nervous-system and craniofacial development (Huang et al., 2025b; Cizelsky et al., 2013).

**Biological evidence**. *SOX11* is a dosage-sensitive transcriptional regulator with strong neurodevelopmental relevance. Human stem-cell models show that *SOX11* haploinsufficiency impairs neuronal differentiation and survival (Turan et al., 2019). *SOX11* also regulates components of SWI/SNF chromatin-remodeling complexes, providing a mechanistic link to Coffin-Siris syndrome and related chromatin-remodeling neurodevelopmental disorders (Decaesteker et al., 2023). Its expression during fetal brain development and in neuronal differentiation programs supports a direct role in neurodevelopment.

**Interpretation**. *De novo* variants in *SOX11* were observed in ASD cohorts. Published human evidence establishes *SOX11* as a syndromic neurodevelopmental disorder gene, with autistic traits reported in a substantial fraction of affected individuals. Model-organism and human cellular studies support roles for *SOX11* in neuronal differentiation, survival, hippocampal function, cortical connectivity, and behavior. Therefore, we designated *SOX11* as a **Tier 1 gene for association with ASD**.

#### *PHF12*

**Description.** *PHF12* encodes PHD finger protein 12 (*PF1*), a chromatin-associated transcriptional corepressor that interacts with *SIN3A*-containing histone deacetylase complexes and regulates transcriptional repression, cell differentiation, and cellular senescence. Heterozygous loss-of-function variants are associated with an autosomal dominant complex neurodevelopmental disorder. Here, we evaluate the evidence supporting an association specifically with autism spectrum disorder (ASD).

**Clinical evidence.** Heterozygous truncating *PHF12* variants have been repeatedly identified in individuals recruited through large ASD sequencing studies. Yuen et al. (2017) identified two de novo variants, including a frameshift and a missense variant, in individuals with ASD from the MSSNG cohort. Satterstrom et al. (2020) subsequently identified two *de novo* protein-truncating variants in ASD cases from the Autism Sequencing Consortium and an additional protein-truncating variant in the Danish iPSYCH cohort. Fu et al. (2022) reported four *de novo* loss-of-function variants in individuals with ASD, including two frameshift, one nonsense, and one splice-site variant.

In February 2025, the ClinGen Intellectual Disability and Autism Gene Curation Expert Panel classified the association between *PHF12* and autosomal dominant complex neurodevelopmental disorder as Definitive. The curation included 12 distinct *de novo* predicted loss-of-function variants observed in 13 individuals across eight publications.

Thus, although human genetic evidence strongly supports *PHF12* as an NDD gene and implicates it in ASD, independently characterized clinical evidence defining ASD as a specific manifestation of *PHF12*-related disease remains limited.

**Model organism evidence.** Graveline et al. (2017) demonstrated that homozygous *Phf12* knockout mice exhibit severe embryonic developmental abnormalities, including global growth retardation, impaired brain, skeletal, and muscle development, and embryonic lethality during mid-to-late gestation. Heterozygous animals developed without overt abnormalities. These findings establish an important role for *PHF12* in embryonic development but do not demonstrate ASD-relevant behavioral abnormalities.

More recently, Fernandez Garcia et al. (2026) investigated *PHF12* alongside other NDD-associated chromatin regulators using CRISPR perturbation in human neuronal cell models and zebrafish. Zebrafish subjected to combined disruption of *phf12* paralogs exhibited behavioral alterations assessed using sleep–wake and visual-startle responses. These phenotypes clustered with those of several other NDD genes, including *CHD2*, *SKI*, and *SMARCC2*. Although the results provide evidence of altered vertebrate behavioral responses following *PHF12* disruption, they do not establish specific abnormalities of social interaction or repetitive behavior characteristic of ASD.

**Biological evidence.** *PHF12* acts as a transcriptional corepressor through recruitment of *SIN3A*-associated chromatin regulatory complexes and histone deacetylases. *SIN3A* is independently implicated in neurodevelopmental disorders, providing a mechanistic connection between *PHF12* dysfunction and altered transcriptional regulation during neural development.

Experimental studies demonstrate that *PHF12* is required for normal cell proliferation, maintenance of nucleolar integrity, and prevention of premature cellular senescence (Graveline et al., 2017). More recent CRISPR perturbation experiments in human induced neural progenitor cells and differentiated neurons implicate *PHF12* in transcriptional networks converging on neuronal differentiation, synaptic biology, and other NDD-associated pathways (Fernandez Garcia et al., 2026).

These findings support the biological plausibility of *PHF12* involvement in ASD-related neurodevelopmental processes, although they do not establish a molecular mechanism specific to autistic behaviors.

**Interpretation.** Vertebrate models and functional experiments demonstrate roles for *PHF12* in embryonic brain development, transcriptional regulation, and neuronal function, but specific ASD-like phenotypes have not been established. Therefore, under our phenotype-specific validation criteria, we designated ***PHF12* as a Tier 3 gene for association with ASD**.

**Prior statistical evidence.** *PHF12* was previously associated with ASD through systematic genetic analyses, including the TADA analysis of Satterstrom et al. (2020), which identified *PHF12* at an FDR between 1% and 5%. The gene is also assigned a high-confidence score of 1 by SFARI Gene. We therefore included a flag for prior statistical evidence, separately from the phenotype-specific evidence tier.

### Candidate associations with CHD (exome-wide)

#### *ALYREF*

**Description.** *ALYREF* encodes Aly/REF export factor, an RNA-binding protein involved in mRNA processing, nuclear export, and recognition of 5-methylcytosine (m⁵C)-modified RNA. *ALYREF* also contributes to genomic stability and regulates cellular proliferation, apoptosis, and stress responses.

**De novo variants in published datasets.** De novo variants observed in the supplied CHD/CDH cohorts:

| **Chromosome** | **Position (hg38)** | **Ref** | **Alt** | **Annotation** | **Recurrence** | **Cohort** |
| --- | --- | --- | --- | --- | --- | --- |
| 17 | 81890776 | A | AC | frameshift | 1 | CDH |
| 17 | 81890796 | G | A | loss-of-function | 1 | CDH |

**Clinical evidence.** Qiao et al. (2021) identified two individuals with de novo likely gene-disrupting variants in *ALYREF* among 827 congenital diaphragmatic hernia (CDH) trios. One individual had isolated left-sided CDH, while the other had right-sided CDH accompanied by a ventricular septal defect (VSD). *ALYREF* was identified as a statistically significant candidate CDH gene (extTADA FDR = 0.033). A subsequent expanded CDH analysis provided additional statistical support for *ALYREF*, although the cohorts overlapped (Qiao et al., 2021; Qiao et al., 2024). The reported VSD provides direct human evidence connecting *ALYREF* variation to congenital structural heart defects. However, only one individual with a documented cardiac malformation was identified, and independent clinical replication of an *ALYREF*-associated CHD phenotype remains limited.

**Model organism evidence.** Cardiac-specific deletion of *Alyref* in adult mice resulted in impaired ventricular contractile function, chamber dilation, myocardial hypertrophy, fibrosis, increased cardiomyocyte DNA damage, and apoptosis. These abnormalities were further exacerbated by doxorubicin exposure, while cardiac-specific *ALYREF* overexpression attenuated cardiotoxic injury (Gao et al., 2025). Additional mouse studies demonstrated that *Alyref* depletion in cardiac fibroblasts impaired extracellular matrix production and exacerbated adverse remodeling following myocardial infarction (Hao et al., 2025), whereas *ALYREF* knockdown reduced pathological remodeling and atrial fibrillation susceptibility in an isoproterenol-induced heart failure model (Nian et al., 2026).

**Biological evidence.** *ALYREF* participates in mRNA export and post-transcriptional regulation through its interaction with m⁵C-modified transcripts. Experimental studies demonstrate roles in cardiomyocyte genomic stability, protection against DNA damage, and regulation of apoptosis through nuclear ribonucleoprotein complexes (Gao et al., 2025). *ALYREF* also regulates extracellular matrix production in cardiac fibroblasts and m⁵C-dependent signaling pathways involved in myocardial hypertrophy and remodeling (Nian et al., 2026). These functions provide biological plausibility for involvement in cardiac disease, although a specific developmental mechanism connecting *ALYREF* disruption to congenital heart malformations has not been established.

**Interpretation.** Experimental studies demonstrate that *ALYREF* disruption produces cardiac functional and structural abnormalities in mouse models, including impaired ventricular contractility, myocardial remodeling, and fibrosis. Although these phenotypes arise primarily in adult cardiac disease models rather than during embryonic heart development, they establish direct vertebrate evidence for the importance of *ALYREF* in cardiac function. In the absence of sufficient replicated clinical evidence for Tier 1 designation, the available vertebrate cardiac phenotypes support designation of ***ALYREF* as a Tier 2 gene for association with CHD**.

#### *LHX2*

**Description.** *LHX2* encodes LIM homeobox 2, a transcription factor containing two LIM protein-interaction domains and a DNA-binding homeodomain. *LHX2* regulates embryonic cell differentiation and tissue patterning, with established roles in neural, ocular, and cardiac development. During cardiogenesis, *LHX2* participates in a transcriptional regulatory network involving *TBX1*, *PITX2*, and *TCF21* that controls the development of pharyngeal mesoderm-derived cardiac structures (Harel et al., 2012).

***De novo* variants in published datasets.** *De novo* variants observed in the supplied CHD cohort:

| **Chromosome** | **Position (hg38)** | **Ref** | **Alt** | **Annotation** | **Recurrence** |
| --- | --- | --- | --- | --- | --- |
| 9 | 124015437 | C | A | loss-of-function | 1 |
| 9 | 124032463 | T | TACGGCAGGAAAAC | frameshift | 1 |

**Clinical evidence.** Schmid et al. (2023) identified 19 individuals from 18 families with heterozygous *LHX2* deletions, likely gene-disrupting variants, or missense variants, establishing *LHX2* haploinsufficiency as a cause of a variable neurodevelopmental disorder. Congenital heart defects were reported in three of 11 individuals with likely pathogenic variants and available cardiac phenotypic information. Two individuals carrying loss-of-function variants, p.Tyr213Ter and p.Gly332AlafsTer, presented with severe hypoplastic left heart syndrome (HLHS), including aortic and mitral atresia. A third individual carrying a frameshift variant had an atrial septal defect, right aortic arch, and vascular ring, although an additional chromosome 15q11.2 duplication was present in this individual.

Subsequently, a large-scale analysis of 11,555 CHD probands identified *LHX2* among 60 genes significantly enriched for heterozygous damaging variants (Sierant et al., 2025). Both individuals carrying damaging de novo *LHX2* variants had aortic and mitral atresia, indicating striking phenotypic concordance. These analyses include overlapping PCGC participants and therefore should not be regarded as independent clinical replication. Nevertheless, the recurrence of severe, closely matched congenital cardiac abnormalities among individuals carrying distinct loss-of-function variants provides substantial clinical support for association with CHD.

**Model organism evidence.** Harel et al. (2012) demonstrated that *Lhx2* is expressed in *ISL1*-positive pharyngeal mesoderm progenitors contributing to cardiac and craniofacial development. Conditional deletion of *Lhx2* in the cardio-craniofacial mesoderm using MesP1-Cre resulted in congenital cardiac malformations in seven of 13 mutant embryos, including ventricular septal defects, tetralogy of Fallot, and double-outlet right ventricle. These defects resemble features of 22q11.2 deletion syndrome and demonstrate a direct requirement for *Lhx2* in cardiac morphogenesis. Furthermore, *Lhx2* deficiency enhanced cardiac and craniofacial abnormalities in *Tbx1* mutant mice, establishing a genetic interaction between these transcription factors during development.

**Biological evidence.** *LHX2* functions within a transcriptional regulatory network controlling specification and differentiation of pharyngeal mesoderm progenitors. Experimental studies identified regulatory interactions among *LHX2*, *TBX1*, *PITX2*, and *TCF21*, linking *LHX2* to pathways required for cardiac outflow tract formation and craniofacial morphogenesis (Harel et al., 2012). These findings provide a mechanistic explanation for the structural cardiac abnormalities observed in *Lhx2*-deficient mice. The established role of *LHX2* haploinsufficiency in human developmental disease further supports the pathogenic relevance of heterozygous loss-of-function variants (Schmid et al., 2023).

**Interpretation.** Published clinical evidence identifies congenital heart defects in individuals with *LHX2* haploinsufficiency, while conditional deletion in mice produces ventricular septal defects and outflow tract malformations directly relevant to the human phenotype. The combination of recurrent, phenotypically concordant human cases and strong vertebrate developmental evidence supports designation of ***LHX2* as a Tier 1 gene for association with CHD**.

#### *KLF2*

**Description.** *KLF2* encodes Krüppel-like factor 2, a zinc-finger transcription factor that regulates endothelial responses to hemodynamic shear stress, vascular development, and cardiac morphogenesis. *KLF2* is expressed in the developing endocardium and regulates endocardial cushion formation, endothelial-to-mesenchymal transition, and heart valve development through transcriptional pathways involving WNT signaling (Goddard et al., 2017; Chiplunkar et al., 2013).

***De novo* variants in published datasets.** *De novo* variants observed in the supplied CHD cohort:

| **Chromosome** | **Position (hg38)** | **Ref** | **Alt** | **Annotation** | **Recurrence** |
| --- | --- | --- | --- | --- | --- |
| 19 | 16325871 | C | T | missense | 1 |
| 19 | 16326854 | A | G | loss-of-function | 1 |
| 19 | 16326964 | G | A | missense | 1 |

**Clinical evidence.** Sierant et al. (2025) identified *KLF2* among 60 genes significantly associated with congenital heart disease through analysis of *de novo* and rare transmitted or unphased damaging variants in 11,555 CHD probands. *KLF2* showed significant enrichment among patients with hypoplastic left heart syndrome (HLHS), with a joint-local FDR of approximately 1.7 × 10⁻⁴ for this phenotype. Berg et al. (2025) subsequently highlighted heterozygous loss-of-function and damaging missense *KLF2* variants identified in patients with aortic and mitral valve defects associated with HLHS, referencing the Sierant et al. cohort. An additional analysis of 3,835 CHD trios identified *KLF2* among transcription factors with significant burdens of predicted deleterious variants (Jeong et al., 2025).

**Model organism evidence.** *Klf2* loss in mice causes severe abnormalities of embryonic cardiac development. Chiplunkar et al. (2013) demonstrated that homozygous *Klf2*-deficient embryos on an FVB/N genetic background develop disorganized and hypocellular atrioventricular endocardial cushions, impaired endothelial-to-mesenchymal transition, delayed atrial septation, myocardial thinning, and embryonic lethality by E11.5. These abnormalities were associated with reduced expression of cardiac developmental regulators, including *Tbx5*, *Gata4*, and *Sox9*. Goddard et al. (2017) demonstrated that endocardial deletion of *Klf2* disrupts cardiac cushion remodeling and valve morphogenesis in mice through impaired *KLF2*–*WNT9B* signaling. In zebrafish, disruption of *klf2a*/*klf2b* impairs endocardial WNT signaling and atrioventricular valve development, including failure of endocardial cells to ingress into the cardiac jelly (Paolini et al., 2021). Additional zebrafish experiments demonstrate that combined *klf2a*/*klf2b* disruption compromises myocardial wall integrity through dysregulation of endocardial FGF signaling (Rasouli et al., 2018). These findings establish a direct requirement for *KLF2* in vertebrate cardiac morphogenesis.

**Biological evidence.** *KLF2* functions as a mechanosensitive transcription factor induced by blood-flow-associated shear stress in endothelial and endocardial cells. During heart valve development, *KLF2* promotes expression of *WNT9B*, which activates canonical WNT signaling in adjacent cardiac cushion mesenchyme and regulates valve leaflet remodeling (Goddard et al., 2017). Experimental studies further link *KLF2* to endothelial-to-mesenchymal transition, cardiac extracellular matrix formation, and transcriptional regulation of developmental factors including *TBX5*, *GATA4*, and *SOX9* (Chiplunkar et al., 2013). These pathways provide direct mechanistic support for the congenital cardiac abnormalities observed in experimental models and human variant carriers.

**Interpretation.** Published human genetic studies demonstrate significant association of *KLF2* variants with CHD, particularly hypoplastic left heart syndrome characterized by severe aortic and mitral valve abnormalities. However, we refrain from designating *KLF2* as a Tier 1 gene due to the evidence being largely statistical Vertebrate models provide strong independent functional support, demonstrating that *KLF2* is required for atrioventricular cushion formation, atrial septation, myocardial integrity, and cardiac valve morphogenesis. The combination of human genotype–phenotype evidence and directly relevant congenital cardiac abnormalities in vertebrate models supports designation of ***KLF2* as a Tier 2 gene for association with CHD**.

## *NR6A1*

**Description.** *NR6A1* encodes nuclear receptor subfamily 6 group A member 1, also known as germ cell nuclear factor (*GCNF*), an orphan nuclear receptor and transcriptional regulator involved in embryonic development, maintenance of cell differentiation, axial patterning, and neural crest specification. *NR6A1* regulates developmental gene expression through repression of pluripotency-associated transcription factors, including *OCT4* and *NANOG*, and activation of gene regulatory programs required for neural crest cell development (Chung et al., 2001; Moore Zajic et al., 2026).

***De novo* variants in published datasets.** *De novo* variants observed in the supplied CHD cohort:

| **Chromosome** | **Position (hg38)** | **Ref** | **Alt** | **Annotation** | **Recurrence** |
| --- | --- | --- | --- | --- | --- |
| 9 | 124536065 | G | GC | frameshift | 1 |
| 9 | 124540170 | G | C | missense | 1 |
| 9 | 124554355 | A | G | missense | 1 |

**Clinical evidence.** Neelathi et al. (2025) identified heterozygous loss-of-function and missense variants in *NR6A1* in six unrelated families affected by a novel autosomal dominant oculo-vertebral-renal syndrome characterized by colobomatous microphthalmia, vertebral abnormalities, and congenital renal anomalies. Functional experiments supported pathogenicity of the identified variants and suggested haploinsufficiency as the principal disease mechanism. However, no congenital heart defects were reported among affected individuals. Additional studies identified heterozygous *NR6A1* variants in patients with congenital renal, vertebral, and uterine anomalies, providing further support for an established developmental disease association (Milo Rasouly et al., 2025; Jacquinet et al., 2026).

**Model organism evidence.** Homozygous deletion of *Nr6a1* in mice causes severe embryonic developmental abnormalities, including abnormal cardiac and pericardial morphology, defective axial elongation, impaired somitogenesis, neural tube defects, and embryonic lethality by E10.5 (Chung et al., 2001). Pericardial distension and cardiovascular dysfunction were observed, although these abnormalities arise alongside severe defects of chorioallantoic fusion and general embryonic morphogenesis, making it difficult to establish a primary cardiac developmental mechanism (Li et al., 2024b).

In zebrafish, morpholino-mediated knockdown of *nr6a1a* and *nr6a1b* resulted in developmental abnormalities including microphthalmia, axial defects, and cardiac edema. Wild-type human *NR6A1* mRNA rescued the morphant phenotype, whereas patient-associated missense variants failed to provide comparable rescue (Neelathi et al., 2025). However, the cardiac edema was not accompanied by a demonstrated specific structural heart malformation.

More recently, Moore Zajic et al. (2026) demonstrated that *NR6A1* is required for neural crest cell specification, formation, and survival in mice. *Nr6a1*-null embryos displayed severe depletion of migratory neural crest cells, including loss of neural crest populations caudal to the first pharyngeal arch, accompanied by reduced expression of neural crest specification and epithelial-to-mesenchymal transition regulators. These findings provide additional developmental evidence relevant to cardiac morphogenesis, given the essential contributions of cardiac neural crest cells to outflow tract development, although cardiac malformations were not directly characterized in this study.

**Biological evidence.** *NR6A1* is a transcriptional regulator involved in maintaining appropriate developmental transitions through repression of pluripotency-associated genes and regulation of cell differentiation. Recent studies demonstrate that *NR6A1* directly regulates transcriptional programs required for neural crest specification, including *FOXD3*, *SOX9*, *SOX10*, and epithelial-to-mesenchymal transition regulators (Moore Zajic et al., 2026). Because neural crest cells contribute to cardiac outflow tract septation and great vessel development, disruption of these pathways provides biological plausibility for involvement of *NR6A1* in congenital cardiac malformations. Nevertheless, a direct molecular mechanism linking *NR6A1* disruption to human structural heart defects has not been established.

**Interpretation.** Vertebrate models demonstrate cardiovascular abnormalities following *Nr6a1* disruption, including pericardial distension in mouse embryos and cardiac edema in zebrafish. Additional studies establish an essential role for *NR6A1* in neural crest specification and development. Although the cardiac phenotypes are relatively nonspecific and may reflect broader embryonic developmental defects, the available vertebrate evidence supports designation of ***NR6A1* as a Tier 2 gene for association with CHD**.

#### *KLK4*

**Description.** *KLK4* encodes kallikrein-related peptidase 4, a secreted serine protease involved in extracellular protein degradation and dental enamel maturation. *KLK4* is expressed predominantly in maturation-stage ameloblasts, where it degrades enamel matrix proteins to facilitate enamel mineralization. Biallelic pathogenic *KLK4* variants cause autosomal recessive hypomaturation amelogenesis imperfecta (Hart et al., 2004; Simmer et al., 2009).

**De novo variants in published datasets.** De novo variants observed in the supplied CHD cohort:

| **Chromosome** | **Position (hg38)** | **Ref** | **Alt** | **Annotation** | **Recurrence** |
| --- | --- | --- | --- | --- | --- |
| 19 | 50909268 | C | A | missense | 1 |

**Clinical evidence.** Biallelic pathogenic variants in *KLK4* are an established cause of autosomal recessive hypomaturation amelogenesis imperfecta, characterized by defective enamel mineralization without a recognized syndromic cardiac phenotype (Hart et al., 2004; Smith et al., 2017).

**Model organism evidence.** *Klk4* knockout mice exhibit defective enamel maturation, characterized by retention of enamel matrix proteins, incomplete mineralization, and rapid abrasion of dental enamel following tooth eruption (Simmer et al., 2009).

**Biological evidence.** *KLK4* is an extracellular serine protease that mediates degradation of enamel matrix proteins during dental enamel maturation. Although extracellular proteolysis contributes broadly to tissue remodeling, the established physiological functions of *KLK4* are primarily associated with enamel mineralization. No specific involvement of *KLK4* in cardiac developmental signaling, endocardial cushion formation, cardiac septation, or heart valve morphogenesis was identified. Therefore, the available functional evidence does not provide a sufficiently specific biological link to congenital heart disease.

**Interpretation.** The available evidence supports designation of ***KLK4* as a Tier 4 gene for association with CHD**.

#### *DSCAML1*

**Description**. *DSCAML1* encodes Down syndrome cell adhesion molecule-like 1, a transmembrane immunoglobulin-superfamily cell adhesion protein involved in neuronal cell adhesion, dendritic organization, synaptic regulation, and neural circuit development.

Variants observed:

| Chromosome | Position | Ref | Alt | Annotation | Recurrence |
| --- | --- | --- | --- | --- | --- |
| 11 | 117437943 | C | T | Missense | 1 |
| 11 | 117437220 | A | G | Missense | 1 |
| 11 | 117797210 | C | A | Missense | 1 |
| 11 | 117437934 | G | A | Missense | 1 |
| 11 | 117521304 | G | T | Missense | 1 |
| 11 | 117776848 | C | G | Missense | 1 |

Clinical traits for the three individuals with *de novo* missense variants with REVEL >0.5:

| Chromosome | Position | Ref | Alt | Inheritance | REVEL | gnomAD v4 Allele Frequency | CHD Traits | Neurodevelopmental Traits | Other Traits |
| --- | --- | --- | --- | --- | --- | --- | --- | --- | --- |
| 11 | 117437943 | C | T | de novo | 0.681 | 0 | HLHS with aortic atresia, mitral stenosis, coarctation | ADHD, DD, intellectual disability, language delay, learning disability | abnormal face shape; epicanthus, esotropia, anxiety |
| 11 | 117437220 | A | G | de novo | 0.842 | 0 | Hypoplastic right heart syndrome with pulmonary atresia | ADHD, ASD, DD, language disorder | anxiety |
| 11 | 117776848 | C | G | de novo | 0.543 | 0 | Right aortic arch; Tetralogy of Fallot with pulmonary atresia and multiple aortopulmonary collaterals | <2 years old at assessement, received early intervention | None |

Abbreviations: ADHD, attention deficit hyperactivity disorder; ASD, autism spectrum disorder; DD, developmental delay; HLHS, hypoplastic left heart syndrome.

**Clinical evidence**. In our CHD cohort, three participants had *de novo* missense variants that were predicted to be damaging by REVEL score > 0.5. Two of the three participants had neurodevelopmental conditions, while the third was under 2 years of age at time of last neurodevelopmental assessment but was receiving early intervention services. GeneMatcher query led to the identification of an additional 11 individuals with rare predicted damaging variants in *DSCAML1*. Two individuals had congenital heart disease, both of whom had neurodevelopmental diagnoses. Between our cohort and the GeneMatcher cases, all of the individuals with congenital heart disease had predicted damaging *de novo* missense variants in *DSCAML1*. They had a variety of congenital heart disease types, ranging from isolated atrial septal defect to hypoplastic left heart syndrome or transposition of the great arteries.

| Chromosome | Position | Ref | Alt | Inheritance | REVEL | gnomAD v4 Allele Frequency | CHD Traits | Neurodevelopmental Traits | Other Traits |
| --- | --- | --- | --- | --- | --- | --- | --- | --- | --- |
| 11 | 117428340 | G | C | de novo | NA | 0 |  | DD, ASD, language regression, stereotypies | low set ears and large smooth philtrum, anxiety |
| 11 | 117428340 | G | C | unknown | NA | 0 |  | DD, ASD, ADHD, language delay, intellectual disability, stereotypies | None |
| 11 | 117428340 | G | C | de novo | NA | 0 | Not available | ASD | Not available |
| 11 | 117428340 | G | C | de novo | NA | 0 | Not available | DD | Not available |
| 11 | 117428340 | G | C | de novo | NA | 0 | Not available | ASD | Not available |
| 11 | 117428340 | G | C | unknown | NA | 0 |  | DD, language delay | congenital type 1 laryngeal cleft, hypotonia, pyloric stenosis, cerebral palsy |
| 11 | 117504009 | G | C | de novo | 0.665 |  | Transposition of the great vessels, ventricular septal defect | DD | Hypotonia, epilepsy, cataracts, microcephaly |
| 11 | 117524979 | G | C | de novo | 0.663 | 0 |  | DD, ASD | clubfoot, Prominent fingertip pads, high palate |
| 11 | 117780705 | C | T | de novo | 0.576 | 0 | Not available | DD | Not available |
| 11 | 117524952 | G | A | de novo | 0.555 | 0.000005 |  | DD, language delay, repetitive mannerisms | Hypotonia |
| 11 | 117480443 | C | A | de novo | 0.51 | 0 | ASD | DD, nonverbal, no independent ambulation | left clubfoot, right rockerbottom foot, congenital hip dysplasia, spastic quadriplegia, hypertonia, bitemporal narrowing, up-slanting palpebral fissures and mild telecanthus noted, wide-spaced nipples, single palmar creases, overlapping of the fingers and toes, seizures, bilateral optic atrophy, congenital hearing loss, eventration of the disphragm and malrotation s/p Ladd procedure |
| 11 | 117505676 | T | C | de novo | 0.377 | 0 |  | DD, language delay | microtia, preaxial hand polydactyly, bifid uvula, larangyeal cleft, Panhypopituitarism, overlapping toe, hypotonia, short stature, Optic atrophy, mixed hearing impairment |
| 11 | 117471875 | G | A | de novo | 0.313 | 0 | Not available | ASD | Not available |
| 11 | 117437191 | A | C | de novo | 0.308 | 0.000002 | Not available | DD | Not available |
| 11 | 117430748 | T | C | de novo | 0.276 | 0 |  | ASD, DD, intellectual disability | Seizures, dystonia, spasticity, nonambulatory |
| 11 | 117524877 | A | G | de novo | 0.263 | 0 | Atrial septal defect, ventricular septal defect, abnormal tricuspid valve |  | Craniosynostosis, short stature |
| 11 | 117433206 | C | A | de novo | 0.2368 | 0 | Not available | Not available | Not available |
| 11 | 117780632 | C | A | de novo | 0.234 | 0 |  | DD, language delay, intellectual disability | clubfoot |
| 11 | 117525014 | T | C | de novo | 0.205 | 0 | Not available | Not available | Congenital diaphragmatic hernia |
| 11 | 117480541 | G | A | de novo | 0.1787 | 3.65952E-05 | Not available | Not available | Not available |
| 11 | 117428585 | T | G |  | 0.178 | 0 |  | ASD, motor delay, language delay with scripted speech, hyperkinesis | Self injurious behaviors |
| 11 | 117428760 | C | G | de novo | 0.151 | 0 |  | ADHD, ASD, DD, language delay | Hypotonia |
| 11 | 117444008 | A | G | de novo | 0.089 | 0.000000684 |  | ASD, DD, language delay |  |
| 11 | 117482075 | G | A | de novo | 0.073 | 0.000012 | Not available | ASD | Not available |

Abbreviations: ADHD, attention deficit hyperactivity disorder; ASD, autism spectrum disorder; DD, developmental delay.

**Model organism evidence**. The Ihara epileptic rat carries a *Dscaml1* defect and shows increased seizure susceptibility, reduced GABAergic neurons in the entorhinal cortex, and abnormal network excitability (Hayase et al., 2020). *Dscaml1* p.Ala2105Thr knock-in mouse showed epileptic spike-and-wave discharges and abnormal GABAergic neuron placement (Hayase et al., 2020). Zebrafish *dscaml1* deficiency impairs retinal patterning, oculomotor function, retinofugal connectivity, and hypothalamic *CRH* neuron development (Ma et al., 2020; Ma et al., 2019; Ma et al., 2023).

**Biological evidence**. *DSCAML1* mediates homophilic cell adhesion and regulates neuronal self-avoidance, dendritic arborization, and synapse formation (Agarwala et al., 2001; Fuerst et al., 2009). Patient-derived variants alter *DSCAML1* protein maturation, degradation, cell-surface localization, or synaptic regulatory function, including loss of normal synapse-number regulation in primary hippocampal neurons (Ogata et al., 2021). The p.Ala2105Thr variant disrupts cell-surface localization and homophilic adhesion, with pharmacological rescue reported in a patient-variant mouse model (Hayase et al., 2020; Hayase et al., 2026).

**Interpretation**. These findings, primarily involving neuronal rather than cardiac development, support designation of *DSCAML1* as a **Tier 4 gene prior to the evidence from this article. We suggest that the clinical data ascertained from GeneMatcher would designate *DSCAML1* as a Tier 1 gene.**

### Candidate associations with CHD (NDD-guided independent filtering)

#### *CHAMP1*

**Description**. *CHAMP1* encodes chromosome alignment-maintaining phosphoprotein 1, a zinc-finger-containing protein involved in kinetochore-microtubule attachment, chromosome segregation, heterochromatin assembly, and homologous recombination repair.

Variants observed:

| Chromosome | Position | REF | ALT | Annotation | Recurrence |
| --- | --- | --- | --- | --- | --- |
| 13 | 114324530 | C | T | pLOF | 1 |
| 13 | 114325101 | G | A | Missense | 1 |
| 13 | 114324035 | C | T | Missense | 1 |

**Clinical evidence**. *CHAMP1* is associated with *CHAMP1*-complex neurodevelopmental disorder. *De novo* loss of function variants in *CHAMP1* have been identified in individuals with developmental delay, intellectual disability, impaired language, hypotonia, and characteristic congenital facial features. As *CHAMP1* encodes only a single exon, it is noted that truncating variants could undergo nonsense mediated decay escape. No CHD-specific clinical evidence identified.

**Model organism evidence**. *Champ1*-deficient mice show neurodevelopmental and behavioral phenotypes, including impaired neuronal development, mild memory deficits, altered social interaction, and depression-like behaviors (Nagai et al., 2022). No cardiac structural defects were reported.

**Biological evidence**. *CHAMP1* regulates chromosome alignment, heterochromatin organization, and homologous recombination repair through interactions with proteins including *POGZ*, HP1α, *SETDB1*, and *REV7*/*MAD2L2* (Hempel et al., 2015; Li et al., 2022a; Li et al., 2025a; Li et al., 2026). Patient-derived cells with *CHAMP1* premature termination codon variants show defects in heterochromatin clustering and homologous recombination repair (Yoshizaki et al., 2024; Li et al., 2025a). *CHAMP1* has also been implicated in skeletal myoblast fusion through interaction with MyoD, but this has not been linked to cardiac morphogenesis or congenital heart disease (Zhang et al., 2026).

Interpretation. These findings, primarily surrounding neurodevelopmental conditions, support designation of *CHAMP1* as a **Tier 4 gene.**

#### *DNM1L*

**Description.** *DNM1L* encodes dynamin-related protein 1 (*DRP1*), a large GTPase required for mitochondrial and peroxisomal fission. Heterozygous pathogenic variants cause a neurodevelopmental and mitochondrial encephalopathy spectrum frequently involving developmental delay and epilepsy. Here, we evaluate the evidence supporting cardiac abnormalities as an additional manifestation of *DNM1L*-related disease.

***De novo* variants in published datasets.** *De novo* variants observed in the published NDD cohorts:

| **Chromosome** | **Position (hg38)** | **Ref** | **Alt** | **Annotation** | **Recurrence** | **Cohort** |
| --- | --- | --- | --- | --- | --- | --- |
| 12 | 32679412 | A | G | missense | 1 | GDX |
| 12 | 32679458 | G | C | missense | 1 | GDX |
| 12 | 32710995 | G | A | missense | 1 | GDX |
| 12 | 32711005 | G | A | missense | 1 | DDD13k |
| 12 | 32731018 | G | A | missense | 1 | DDD13k |
| 12 | 32731118 | C | G | missense | 1 | GDX |
| 12 | 32731362 | C | T | missense | 3 | GDX |
| 12 | 32731447 | G | A | missense | 1 | GDX |
| 12 | 32742666 | A | G | missense | 1 | GDX |

*De novo* variants observed in the analyzed CHD/CDH cohorts:

| **Chromosome** | **Position (hg38)** | **Ref** | **Alt** | **Annotation** | **Recurrence** | **Cohort** |
| --- | --- | --- | --- | --- | --- | --- |
| 12 | 32708152 | G | C | loss-of-function | 1 | CHD |
| 12 | 32742591 | T | C | missense | 1 | CHD |

**Clinical evidence.** Although *DNM1L* is primarily associated with neurological disease, several published reports establish cardiac involvement, particularly severe infantile cardiomyopathy, as an additional manifestation.

A 2019 report described an eight-month-old girl with a de novo *DNM1L* p.Glu410Lys variant, developmental delay, hypotonia, and severe mitochondrial cardiomyopathy progressing to congestive heart failure, cardiogenic shock, and death (Vandeleur et al., 2019). Nolden et al. (2022) subsequently reported additional individuals carrying de novo heterozygous *DNM1L* variants, including patients with hypertrophic or dilated cardiomyopathy. The study demonstrated that the pathogenic variants impair mitochondrial and peroxisomal fission through distinct molecular mechanisms.

Berti et al. (2024) described a girl with progressive infantile encephalopathy, hypertrophic cardiomyopathy, and fatal paroxysmal vomiting without epilepsy, further extending the recognized cardiac phenotype. Magistrati et al. (2025) reported another individual carrying a de novo p.Gly401Ser variant who developed severe hypertrophic cardiomyopathy and died of heart failure. Functional experiments demonstrated a deleterious dominant-negative effect on mitochondrial dynamics.

Additional patient-derived cellular studies confirmed cardiac dysfunction in two children with *DNM1L* variants (Osawa et al., 2025). More recent clinical reviews recognize cardiomyopathy as an uncommon but potentially life-threatening manifestation of *DNM1L*-related disease.

**Model organism evidence.** Experimental studies provide strong evidence that *DNM1L* is required for cardiac development and function.

Ashrafian et al. (2010) identified a dominant *Dnm1l* mutation in the mouse model that causes dilated cardiomyopathy and congestive heart failure. Heterozygous mutant mice exhibited impaired mitochondrial morphology, reduced respiratory enzyme complex abundance, and myocardial ATP depletion, demonstrating that disruption of mitochondrial fission can directly cause cardiac disease.

More specifically, Zhao et al. (2022) investigated the role of *Dnm1l* during embryonic cardiac development using conditional deletion in second-heart-field-derived structures. Deletion of *Dnm1l* using *Mef2c*-AHF-Cre resulted in severe right ventricular developmental defects, including reduced ventricular size, abnormal cardiomyocyte organization, myocardial wall thinning, and ventricular noncompaction. At E15.5, noncompaction abnormalities were evident in both right and left ventricles, and mutant embryos died before E17.5.

The cardiac defects were associated with profound disruption of mitochondrial morphology and function, increased cardiomyocyte death, and reduced myocardial protein synthesis. These findings demonstrate a direct requirement for *DNM1L* during embryonic cardiac morphogenesis rather than solely for maintenance of postnatal cardiac function.

**Biological evidence.** *DNM1L* regulates mitochondrial division, mitochondrial quality control, and maintenance of cellular energy metabolism. These processes are particularly important in cardiomyocytes because of their high energetic requirements.

Zhao et al. (2022) demonstrated that *Dnm1l* deficiency in embryonic cardiomyocytes activates AMPK signaling and disrupts an AMPK–*SIRT7*–GABPB regulatory pathway, reducing transcription of ribosomal protein genes and cellular protein synthesis. This mechanism links impaired mitochondrial dynamics directly to defective cardiomyocyte growth and ventricular development.

Further mechanistic evidence comes from patient-derived induced pluripotent stem cell cardiomyocytes. Osawa et al. (2025) demonstrated that cardiomyocytes derived from two individuals with *DNM1L* variants exhibited abnormally elongated mitochondria, reduced mitochondrial membrane potential, impaired oxidative respiration and ATP production, abnormal intracellular calcium handling, and reduced contractile and diastolic function. These findings provide direct functional support for cardiac involvement in human *DNM1L*-related disease.

**Interpretation.** Published clinical evidence demonstrates that pathogenic *DNM1L* variants can cause severe infantile cardiomyopathy and heart failure, establishing cardiac involvement as a recognized additional manifestation of *DNM1L*-related disease. However, these clinical observations predominantly concern myocardial dysfunction rather than congenital structural cardiac malformations.

Vertebrate models provide more directly relevant evidence for congenital heart development. Conditional deletion of *Dnm1l* in the embryonic second heart field produces severe right ventricular developmental defects and ventricular noncompaction, while other mouse models and human patient-derived cardiomyocytes demonstrate the importance of mitochondrial fission for cardiac function. Although the mechanisms of the observed CHD variants have not been established, particularly for the predicted loss-of-function allele, the available vertebrate developmental evidence supports designation of ***DNM1L* as a Tier 2 gene for association with CHD**.

#### *FGF12*

**Description.** *FGF12*, also known as *FHF1*, encodes an intracellular fibroblast growth factor homologous factor that regulates voltage-gated sodium channel function. Heterozygous pathogenic gain-of-function variants cause developmental and epileptic encephalopathy 47. Here, we evaluate the evidence supporting congenital structural cardiac abnormalities as an additional manifestation of *FGF12*-related disease.

**Clinical evidence.** Published human studies provide preliminary evidence linking *FGF12* variation to congenital structural cardiac abnormalities, particularly heterotaxy. Rigler et al. (2015) identified a 224-kb deletion involving *FGF12* in an infant with classic heterotaxy, a developmental disorder characterized by abnormalities of visceral laterality and congenital heart defects. Hagen et al. (2016) subsequently identified a 22-kb duplication overlapping *FGF12* in an independent heterotaxy cohort. Although these observations implicate the *FGF12* locus in congenital cardiac malformations, they do not establish *FGF12*-specific causality or a consistent disease mechanism.

Additional clinical studies have suggested an association between *FGF12* and cardiac arrhythmias. Hennessey et al. (2013) identified a rare heterozygous *FGF12* p.Gln7Arg variant in a patient with Brugada syndrome and demonstrated impaired interaction between the mutant protein and the cardiac sodium channel NaV1.5. Li et al. (2017) subsequently reported rare *FGF12* variants in patients with idiopathic ventricular tachycardia. However, these associations have not been convincingly replicated. In January 2026, ClinGen classified the *FGF12*–Brugada syndrome relationship as Disputed because of insufficient supporting clinical genetic evidence.

More recently, a patient with *FGF12*-related developmental and epileptic encephalopathy carrying a de novo p.Gly50Ser variant was reported to have prolonged ictal asystole requiring pacemaker implantation (Piotrowski et al., 2025). Echocardiography additionally revealed a small atrial septal defect. Although this observation provides a potential clinical connection between *FGF12*-related disease and structural CHD, the contribution of the variant to the septal defect remains uncertain, and the asystole was temporally associated with seizures.

Together, these observations provide preliminary clinical evidence for cardiac involvement in *FGF12*-related disease. However, the available reports do not establish a replicated, variant-specific association with congenital structural heart defects.

**Model organism evidence.** Experimental studies demonstrate that *FGF12* contributes to cardiac electrical function, although no congenital structural cardiac abnormalities resulting from *FGF12* disruption have been established in vertebrate models.

Santucci et al. (2022) investigated cardiac conduction in *Fhf1*/*Fgf12*-deficient mice. Homozygous *Fhf1* knockout mice exhibited temperature-dependent atrial conduction slowing, including prolonged P-wave duration at elevated temperatures. Electrophysiological recordings demonstrated reduced peak sodium current density in atrial cardiomyocytes. Similar sodium current abnormalities were observed following *FGF12* deletion in human induced pluripotent stem cell-derived cardiomyocytes.

Additional evidence comes from mice carrying the recurrent human DEE-associated *FGF12* p.Arg52His variant (Velíšková et al., 2021). Heterozygous mutant mice developed severe early-onset epilepsy and sudden death associated with seizure-induced bradycardia. Although the mutant protein altered sodium channel inactivation in cardiomyocyte experiments, baseline cardiac rhythm was normal before seizures, suggesting that the observed bradycardia was primarily seizure-associated. No congenital cardiac malformations were reported in these animals.

Thus, the available vertebrate models support involvement of *FGF12* in cardiac conduction and seizure-associated autonomic dysfunction, but do not provide direct evidence of congenital structural heart defects sufficient for Tier 2 designation.

**Biological evidence.** *FGF12* belongs to the intracellular fibroblast growth factor homologous factor family and regulates voltage-gated sodium channels through interactions with their intracellular domains. Unlike canonical secreted fibroblast growth factors, *FGF12* primarily functions as an intracellular regulator rather than through classical FGF receptor signaling.

In cardiomyocytes, *FGF12* interacts with NaV1.5, encoded by *SCN5A*, and modulates sodium current density, channel inactivation, and electrical conduction (Hennessey et al., 2013; Santucci et al., 2022). Additional experimental studies demonstrate that *FGF12* isoforms regulate cardiac late sodium current, a mechanism relevant to arrhythmogenesis (Chakouri et al., 2022).

**Interpretation.** Vertebrate experiments demonstrate that *FGF12* disruption affects cardiac sodium channel activity, atrial conduction, and seizure-associated cardiac rhythm. These findings concern cardiac electrophysiology rather than congenital cardiac morphogenesis, and no direct structural cardiac defects have been demonstrated in *FGF12*-deficient vertebrate models. Thus, although *FGF12* has established biological functions relevant to cardiac physiology, the available evidence is insufficient for Tier 1 or Tier 2 designation under our phenotype-specific validation criteria. Therefore, we designated ***FGF12* as a Tier 3 gene for association with CHD**.

## *H1-4*

**Description.** *H1-4* (formerly *HIST1H1E*) encodes histone H1.4, a linker histone involved in chromatin compaction and transcriptional regulation. Heterozygous C-terminal frameshift variants cause Rahman syndrome, a neurodevelopmental disorder characterized by intellectual disability and multisystem abnormalities.

**Clinical evidence.** Burkardt et al. (2019) characterized 30 individuals carrying heterozygous C-terminal protein-truncating *H1-4* variants and reported cardiac abnormalities in 13 individuals (43%). These included atrial septal defects in nine patients, ventricular septal defects in three patients, patent foramen ovale in one, patent ductus arteriosus in one, and persistent superior vena cava in one, with some individuals presenting multiple abnormalities.

A subsequent clinical synthesis in GeneReviews summarized congenital cardiac abnormalities or abnormal echocardiographic findings in 16 of 41 evaluated individuals (40%), with atrial septal defect representing the most frequently reported abnormality (Burkardt et al., 2020).

More recently, Barakat et al. (2026) reported an infant carrying a *de novo* mosaic pathogenic *H1-4* frameshift variant, c.435dupC (p.Thr146HisfsTer50), with two atrial septal defects and a muscular ventricular septal defect. The variant was present in approximately 28% of sequencing reads. This case provides additional genotype-matched evidence for congenital structural cardiac involvement in *H1-4*-related disease.

Lubin et al. (2025) performed an expanded phenotypic assessment of 192 individuals with germline histonopathies, including 55 individuals with *HIST1H1E* syndrome. Cardiac or circulatory anomalies were reported in approximately 44% of evaluable *HIST1H1E* cases, although this frequency did not meet the study's predefined threshold of greater than 51% for designation as a characteristic phenotypic feature. Thus, the study supports a relatively frequent occurrence of cardiac abnormalities but does not establish cardiac disease as a predominant manifestation.

Taken together, the published clinical observations demonstrate recurrent congenital septal and vascular anomalies in individuals with pathogenic *H1-4* variants, supporting congenital heart disease as a component of the established phenotypic spectrum.

**Model organism evidence.** Single-gene disruption of the mouse H1.4 ortholog, *H1f4* (formerly *Hist1h1e*), does not produce major overt developmental abnormalities, consistent with functional redundancy among linker histone subtypes. In contrast, combined deletion of multiple H1 subtypes causes severe embryonic developmental abnormalities and lethality during midgestation (Fan et al., 2001; Fan et al., 2003).

**Biological evidence.** Histone H1.4 contributes to chromatin compaction, nucleosome spacing, and transcriptional regulation. Pathogenic *H1-4* variants associated with Rahman syndrome cluster within a narrow region of the C-terminal domain and generate abnormal proteins with altered C-terminal sequences rather than simple loss of one functional allele.

Tatton-Brown et al. (2017) and Burkardt et al. (2019) demonstrated that disease-associated variants predominantly involve C-terminal frameshifts producing a characteristic altered reading frame. These variants are thought to escape nonsense-mediated decay and disrupt normal chromatin binding.

Flex et al. (2019) demonstrated that mutant H1.4 proteins alter chromatin organization, promote premature cellular senescence, and impair normal cellular proliferation. Additional epigenetic studies identified a distinctive DNA methylation signature in cells carrying pathogenic *H1-4* variants.

**Interpretation.** Published clinical evidence demonstrates congenital structural cardiac abnormalities in a substantial proportion of individuals with *H1-4*-related disease, particularly atrial and ventricular septal defects. The largest early clinical series identified cardiac abnormalities in 13 of 30 individuals, and subsequent clinical reports provide additional examples involving pathogenic C-terminal frameshift variants.

Although direct vertebrate evidence of structural cardiac malformations is lacking and the precise developmental mechanism remains uncertain, the recurrent human genotype–phenotype observations provide sufficient clinical evidence for association with congenital heart disease. Therefore, we designated ***H1-4* as a Tier 1 gene for association with CHD**.

#### *RHOBTB2*

**Description.** *RHOBTB2* encodes an atypical Rho-family GTPase involved in *CUL3*-dependent protein ubiquitination. Heterozygous pathogenic missense variants cause an autosomal dominant neurodevelopmental disorder associated with developmental delay, epilepsy, and movement abnormalities. Here, we evaluate the evidence supporting congenital structural heart defects as an additional manifestation of *RHOBTB2*-related disease.

**Clinical evidence.** None identified.

**Model organism evidence.** None identified.

**Biological evidence.** None identified.

**Interpretation.** Although *RHOBTB2* is an established neurodevelopmental disease gene, no convincing clinical, model-organism, or biological evidence supporting an association with congenital structural heart defects was identified. Therefore, we designated ***RHOBTB2* as a Tier 4 gene for association with CHD**.

#### *SEPTIN2*

**Description.** *SEPTIN2* encodes septin-2, a GTP-binding cytoskeletal protein involved in septin filament assembly, cytokinesis, and cellular organization. Heterozygous pathogenic missense variants cause a neurodevelopmental disorder associated with developmental delay and intellectual disability.

**Clinical evidence.** Weiss et al. (2026) characterized seven individuals from six families carrying heterozygous pathogenic *SEPTIN2* missense variants associated with a syndromic neurodevelopmental disorder. Congenital ventricular septal defects were reported in two individuals from unrelated families.

Individual 2 carried the heterozygous p.Arg138Thr variant, inherited from an affected mother in whom the variant had arisen *de novo*. In addition to mild global developmental delay, the individual presented with intrauterine growth restriction, bilateral hearing loss, cleft palate, ptosis, and a ventricular septal defect.

Individual 7 carried a *de novo* p.Phe36Val variant and presented with a ventricular septal defect, cleft lip and palate, and short stature. Notably, this individual initially demonstrated normal cognitive development and underwent genetic evaluation because of congenital malformations rather than neurodevelopmental abnormalities.

These observations provide direct human evidence of congenital structural heart defects in individuals with pathogenic *SEPTIN2* variants. Although the number of affected individuals remains small, the occurrence of ventricular septal defects in two unrelated families supports cardiac septal abnormalities as a potential component of the *SEPTIN2*-associated phenotypic spectrum.

**Model organism evidence.** None identified.

**Biological evidence.** *SEPTIN2* is a component of the septin cytoskeleton, which regulates cytokinesis and cytoskeletal organization. Ahuja et al. (2006) demonstrated that *SEPTIN2*, together with *SEPTIN6*, *SEPTIN7*, and *SEPTIN9*, is highly expressed in embryonic cardiomyocytes, with expression declining around birth. In dividing embryonic cardiomyocytes, these septins localize to the cleavage furrow, and *SEPTIN2* localization depends on interactions with ROCK signaling and the actomyosin cytoskeleton. These observations implicate *SEPTIN2* in cellular processes involved in embryonic cardiac growth.

Weiss et al. (2026) demonstrated that pathogenic *SEPTIN2* missense variants disrupt septin-2 homodimerization and impair the assembly of higher-order septin filaments through a dominant-negative mechanism. Although the consequences of these variants have not been directly investigated in developing cardiac tissue, disruption of septin-dependent cytoskeletal organization provides a plausible mechanism for congenital cardiac abnormalities.

**Interpretation.** Published clinical evidence identifies ventricular septal defects in two unrelated individuals carrying pathogenic *SEPTIN2* missense variants, including one individual whose clinical presentation was dominated by congenital malformations rather than neurodevelopmental impairment. Biological studies further demonstrate the involvement of *SEPTIN2* in embryonic cardiomyocyte cytokinesis and show that pathogenic missense variants impair septin filament assembly. Although direct vertebrate evidence of structural cardiac malformations is lacking, the available clinical observations support congenital structural cardiac abnormalities as a secondary manifestation of *SEPTIN2*-related disease. Therefore, we designated ***SEPTIN2* as a Tier 1 gene for association with CHD**.

#### *NALCN*

**Description.** *NALCN* encodes a voltage-independent, nonselective sodium leak channel involved in regulation of neuronal excitability. Heterozygous pathogenic gain-of-function variants cause congenital contractures of the limbs and face, hypotonia, and developmental delay (CLIFAHDD syndrome), whereas biallelic loss-of-function variants cause infantile hypotonia with psychomotor retardation and characteristic facies (IHPRF1). Here, we evaluate the evidence supporting congenital structural heart defects as an additional manifestation of *NALCN*-related disease.

**Clinical evidence.** Chong et al. (2015) characterized 14 unrelated individuals carrying de novo heterozygous *NALCN* missense variants associated with CLIFAHDD syndrome or related distal arthrogryposis phenotypes. One individual had a small ventricular septal defect, while another had mitral valve prolapse.

**Model organism evidence.** None identified.

**Biological evidence.** None identified.

**Interpretation.** Published clinical report documents congenital structural cardiac abnormalities, particularly atrial and ventricular septal defects, in several individuals with pathogenic *NALCN* variants. These observations include an individual with a *de novo* heterozygous variant and individuals with biallelic loss-of-function variants, suggesting that congenital cardiac abnormalities may occur across the *NALCN*-related disease spectrum. Therefore, we designated ***NALCN* as a Tier 1 gene for association with CHD**.

### Candidate associations with DEE (exome-wide)

#### *DLGAP4*

**Description**. *DLGAP4* encodes discs large-associated protein 4, also known as *SAPAP4*, a postsynaptic density scaffold protein that helps organize excitatory synapses through the *PSD95*-SAPAP-SHANK complex. *DLGAP4* also has non-synaptic roles in cortical development, including regulation of ventricular surface integrity and neuronal migration.

Variants observed:

| **chromosome** | **position** | **ref** | **alt** | **annotation** | **recurrence** |
| --- | --- | --- | --- | --- | --- |
| 20 | 36432329 | G | A | loss-of-function | 1 |
| 20 | 36446745 | G | A | missense | 1 |

**Clinical evidence**. Romero et al. described an individual with subcortical heterotopia and an *EML1*-like cortical malformation phenotype carrying a *DLGAP4* variant, and showed that wild-type but not patient-mutant *DLGAP4* rescued the mouse cortical knockdown phenotype (Romero et al., 2022). A balanced chromosomal translocation disrupting *DLGAP4* segregated with early-onset cerebellar ataxia across multiple generations and was associated with epigenetic remodeling and dysregulated *DLGAP4* expression (Minocherhomji et al., 2014). An additional report described monozygotic twins with autism spectrum disorder and a chromosomal rearrangement affecting *DLGAP4* (REF: ASHG 2019).

**Model organism evidence**. Heterozygous *Dlgap4* knockout mice show disrupted ventricular surface integrity and neuronal migration defects (Romero et al., 2022). *Dlgap4* knockdown in mouse cortex alters radial glial progenitor behavior and actin cytoskeleton dynamics, and the phenotype is rescued by wild-type but not patient-mutant *DLGAP4* (Romero et al., 2022). Homozygous *Dlgap4*-deficient mice show cognitive impairment, abnormal vocal communication, impaired social interaction, autistic-like behavior, altered dendritic spine density, synaptic defects, hyperactivity, impulsivity, memory deficits, and reduced prepulse inhibition (Schob et al., 2019; Wang et al., 2023b).

**Biological evidence**. *DLGAP4* is a core component of the excitatory postsynaptic density and links *PSD95*-family proteins to SHANK proteins, thereby helping organize glutamatergic synaptic architecture and signaling (Rasmussen et al., 2017). *DLGAP4* is expressed in developing cortical progenitors and in cerebellar neurons, including Purkinje cells, consistent with the reported cortical malformation and cerebellar ataxia phenotypes (Romero et al., 2022; Minocherhomji et al., 2014). Functional studies support roles in radial glial integrity, neuronal migration, synaptic morphology, and postsynaptic protein organization (Romero et al., 2022; Schob et al., 2019; Wang et al., 2023b).

**Interpretation**. Published human evidence links heterozygous *DLGAP4* disruption to cortical malformation, cerebellar ataxia, and autism spectrum disorder, and mouse models show neurodevelopmental, behavioral, and synaptic phenotypes. Therefore, we designated *DLGAP4* as a **Tier 1 gene for association with encephalopathic epilepsy**.

#### *RETREG2*

**Description.** *RETREG2* (formerly *FAM134A*) encodes reticulophagy regulator 2, an endoplasmic reticulum (ER)-resident protein involved in selective autophagic degradation of the ER (ER-phagy). *RETREG2* contains a reticulon-homology domain that promotes ER membrane remodeling and an LC3-interacting region that facilitates recruitment of autophagic machinery. Together with its paralogs *RETREG1* (*FAM134B*) and *RETREG3* (*FAM134C*), *RETREG2* regulates ER morphology, proteostasis, and cellular responses to ER stress (Reggio et al., 2021).

***De novo* variants in published datasets.** *De novo* variants observed in the supplied DEE cohort:

| **Chromosome** | **Position (hg38)** | **Ref** | **Alt** | **Annotation** | **Recurrence** |
| --- | --- | --- | --- | --- | --- |
| 2 | 219182249 | C | G | missense | 1 |
| 2 | 219182307 | CAGTG | C | frameshift | 1 |

**Clinical evidence.** No published clinical case reports or case series establishing an association between heterozygous *RETREG2* variants and developmental and epileptic encephalopathy, epilepsy, or related neurodevelopmental disorders were identified. Although dysfunction of other ER-phagy receptors, particularly *RETREG1*/*FAM134B*, has been associated with hereditary neurological disease, these findings do not establish a direct disease association for *RETREG2*.

**Model organism evidence.** Systematic phenotyping by the International Mouse Phenotyping Consortium identified increased freezing behavior in homozygous *Retreg2* knockout mice (*Retreg2*^em2(IMPC)Ccpcz), providing evidence of altered neurobehavioral function. Additional abnormalities included retinal, cardiac, and immune-system phenotypes. However, no seizures, epileptiform activity, or altered seizure susceptibility were reported in these animals.

Iavarone et al. (2024) investigated the functions of *FAM134*-family ER-phagy receptors using single and combined knockout mice. Young mice lacking individual Fam134 family members, including *Fam134a*/*Retreg2*, showed no major overt neurological abnormalities. Severe progressive motor and sensory dysfunction, characterized by hindlimb paralysis, impaired motor coordination, degeneration of peripheral motor and sensory axons, and premature mortality, was observed following combined *Fam134b*/*Fam134c* deletion, but not following double knockouts involving *Fam134a*. These results establish the importance of FAM134-family proteins in nervous system maintenance while indicating that the pronounced neurodegenerative phenotypes cannot be attributed directly to *RETREG2* loss.

Additional experimental studies support a role for *RETREG2* in neuronal homeostasis. Lim et al. (2025) demonstrated that reduced *FAM134A* expression contributes to impaired ER-phagy, ER stress, synaptic loss, and neuronal apoptosis following ethanol exposure. Restoring *FAM134A* expression protected cultured neuronal cells against these abnormalities, while pharmacological restoration of hippocampal ER-phagy in ethanol-exposed mice improved cognitive function. Although these experiments support neuronal relevance, they do not establish a developmental or epilepsy-specific phenotype resulting from germline *Retreg2* deficiency.

**Biological evidence.** *RETREG2* mediates selective ER turnover through its interaction with autophagic proteins and contributes to maintenance of ER morphology and proteostasis (Reggio et al., 2021). Hoyer et al. (2024) demonstrated that FAM134-family receptors participate in extensive remodeling of the ER proteome during human induced-neuron differentiation. Combined deletion of *FAM134A* and *FAM134C* impaired ER protein turnover, whereas individual receptor deletion produced more limited effects, indicating functional redundancy.

**Interpretation.** Systematic mouse knockout phenotyping demonstrates altered freezing behavior, and experimental studies support roles for *RETREG2* in neuronal ER homeostasis, synaptic maintenance, and protection against neuronal injury. Therefore, we designated ***RETREG2* as a Tier 2 gene for association with DEE**.

#### *EBF2*

**Description.** *EBF2* encodes early B-cell factor 2, a member of the Collier/Olf/EBF family of transcription factors involved in neuronal differentiation, migration, and specification. *EBF2* is particularly important for cerebellar Purkinje neuron development, cortical neuronal migration, and peripheral nerve maturation. It also regulates brown adipocyte differentiation and metabolic homeostasis (Corradi et al., 2003; Croci et al., 2006; Hoxha et al., 2013).

***De novo* variants in published datasets.** *De novo* variants observed in the supplied DEE cohort:

| **Chromosome** | **Position (hg38)** | **Ref** | **Alt** | **Annotation** | **Recurrence** |
| --- | --- | --- | --- | --- | --- |
| 8 | 25887844 | C | T | missense | 1 |
| 8 | 25908475 | T | A | missense | 1 |

**Clinical evidence.** No published clinical case reports or case series establishing an association between heterozygous *EBF2* variants and developmental and epileptic encephalopathy or epilepsy were identified.

A previous cross-disorder analysis of *de novo* mutations in neuropsychiatric disorders identified *EBF2* as a candidate associated with epileptic encephalopathy at FDR between 1% and 5% (Li et al., 2022b). This provides prior statistical evidence for the proposed association, although possible overlap with the analyzed cohorts limits its independence.

**Model organism evidence.** *Ebf2* knockout mice exhibit pronounced neurological and neurodevelopmental abnormalities. Croci et al. (2006) demonstrated that *Ebf2* deficiency disrupts the migration and specification of cerebellar Purkinje neurons, resulting in selective Purkinje cell apoptosis, reduced cerebellar size, abnormal cerebellar foliation, disrupted cortical topography, ataxic gait, and motor deficits.

Hoxha et al. (2013) further characterized the neurological consequences of *Ebf2* deficiency and demonstrated impaired motor coordination and motor learning. Electrophysiological recordings from surviving Purkinje neurons revealed increased input resistance, reduced action potential threshold, decreased first-spike latency, increased initial firing frequency, and reduced afterhyperpolarization. These abnormalities indicate altered intrinsic neuronal excitability and impaired cerebellar output signaling.

Additional studies identified defects in forebrain development. Chiara et al. (2012) demonstrated delayed migration of Cajal–Retzius neurons from the cortical hem in *Ebf2*-null mice, accompanied by reduced somatosensory cortical thickness and altered early neuronal progenitor proliferation. However, the migratory defect was transient and did not produce major cortical lamination abnormalities.

Corradi et al. (2003) additionally reported impaired migration of gonadotropin-releasing hormone neurons and peripheral neuropathy in *Ebf2*-null mice. Subsequent studies identified both Schwann cell and axonal abnormalities contributing to peripheral motor neuropathy (Giacomini et al., 2011).

Together, these experiments establish a direct requirement for *EBF2* in vertebrate neuronal development, neuronal excitability, and neurological function. Nevertheless, spontaneous seizures, epileptiform EEG abnormalities, or increased seizure susceptibility have not been demonstrated in *Ebf2*-deficient mice.

**Biological evidence.** *EBF2* regulates transcriptional programs required for neuronal differentiation, migration, and acquisition of neuronal subtype identity. In the developing cerebellum, *EBF2* controls the specification and survival of distinct Purkinje neuron populations and contributes to establishment of cerebellar cortical organization (Croci et al., 2006; Chung et al., 2008). *EBF2* also regulates intrinsic electrophysiological properties of mature Purkinje neurons, providing a direct link between *EBF2* function and neuronal activity (Hoxha et al., 2013).

During forebrain development, *EBF2* participates in the migration and distribution of Cajal–Retzius neurons, which provide developmental signals required for cortical organization (Chiara et al., 2012). These functions provide biological plausibility for involvement of *EBF2* in neurodevelopmental disease and neuronal circuit dysfunction, although a specific mechanism connecting *EBF2* disruption to epileptogenesis has not been established.

**Interpretation.** Previous statistical analyses have implicated *EBF2* in epileptic encephalopathy, and vertebrate knockout models demonstrate pronounced neurological abnormalities, including defective cerebellar development, impaired neuronal migration, motor dysfunction, and altered Purkinje neuron firing properties. Although these phenotypes do not establish seizure susceptibility, they provide direct evidence that *EBF2* is required for normal neuronal development and electrophysiological function. Therefore, we designated ***EBF2* as a Tier 2 gene for association with DEE**.

#### *C1QTNF6*

**Description.** *C1QTNF6* encodes C1q/TNF-related protein 6 (*CTRP6*), a secreted glycoprotein belonging to the adiponectin-related protein family. *CTRP6* contains a collagen-like domain and a C-terminal globular C1q domain and participates in regulation of complement activation, inflammation, and metabolic homeostasis. *CTRP6* suppresses activation of the alternative complement pathway through competition with complement factor B for binding to C3(H₂O) (Murayama et al., 2015).

***De novo* variants in published datasets.** *De novo* variants observed in the supplied DEE cohort:

| **Chromosome** | **Position (hg38)** | **Ref** | **Alt** | **Annotation** | **Recurrence** |
| --- | --- | --- | --- | --- | --- |
| 22 | 37182572 | C | G | missense | 1 |
| 22 | 37182585 | G | A | missense | 1 |

**Clinical evidence.** No published clinical case reports or case series establishing an association between heterozygous *C1QTNF6* variants and developmental and epileptic encephalopathy, epilepsy, or related neurodevelopmental disorders were identified.

**Model organism evidence.** Murayama et al. (2015) generated *C1qtnf6* knockout mice and demonstrated increased susceptibility to experimental autoimmune encephalomyelitis (EAE), an inflammatory demyelinating disease model affecting the central nervous system. Although the incidence of induced disease was similar between knockout and wild-type animals, *C1qtnf6*-deficient mice exhibited significantly increased disease severity. This phenotype was associated with increased complement activation, consistent with the established role of *CTRP6* as a regulator of the alternative complement pathway. However, knockout mice showed no obvious baseline abnormalities before six months of age, and the increased EAE severity was attributed primarily to altered immune regulation rather than a demonstrated intrinsic neuronal defect.

Additional experiments demonstrated neuroprotective effects of *CTRP6* in mouse models of acquired neurological injury. Liu et al. (2021) showed that *CTRP6* overexpression attenuated sevoflurane-induced cognitive impairment, improving learning and memory performance in the Morris water maze. *CTRP6* overexpression also reduced neuronal apoptosis and promoted AKT phosphorylation in brain tissue and cultured neuronal cells.

Zhao et al. (2024b) investigated the effects of *CTRP6* in diabetic mice subjected to cerebral ischemia–reperfusion injury. Brain-targeted *CTRP6* overexpression reduced cerebral infarct volume, neurological deficits, neuroinflammation, oxidative stress, and neuronal apoptosis. These protective effects were dependent on *SIRT1* signaling, as *SIRT1* depletion abolished the benefits of *CTRP6* overexpression.

**Biological evidence.** Experimental studies demonstrate that *CTRP6* influences neuronal survival through signaling pathways involved in apoptosis and cellular stress responses, including PI3K–AKT and *SIRT1*-dependent signaling (Liu et al., 2021; Zhao et al., 2024b). These findings provide biological plausibility for neurological involvement, although no direct molecular mechanism connecting *CTRP6* disruption to epileptogenesis or developmental epileptic encephalopathy has been established.

**Interpretation.** Vertebrate experiments demonstrate that *C1QTNF6* deficiency increases the severity of experimentally induced CNS autoimmune disease, while *CTRP6* overexpression protects against cognitive impairment and neuronal injury in mouse models. These findings establish neurological relevance but primarily reflect inflammatory and acquired injury mechanisms rather than intrinsic neurodevelopmental or epilepsy-specific phenotypes. The available evidence supports designation of ***C1QTNF6* as a Tier 2 gene for association with DEE**.

#### *NEDD9*

**Description.** *NEDD9* encodes neural precursor cell expressed, developmentally down-regulated 9, also known as *HEF1* or *CAS-L*, a member of the Crk-associated substrate (CAS) family of intracellular scaffolding proteins. *NEDD9* regulates integrin-associated signaling, cytoskeletal organization, cell adhesion, migration, and neuronal differentiation. It is expressed in developing neural progenitors and in the adult brain, particularly in the hippocampus, where it contributes to dendritic spine maintenance and cognitive function (Vogel et al., 2010; Knutson et al., 2016).

**De novo variants in published datasets.** De novo variants observed in the supplied DEE cohort:

| **Chromosome** | **Position (hg38)** | **Ref** | **Alt** | **Annotation** | **Recurrence** |
| --- | --- | --- | --- | --- | --- |
| 6 | 11185313 | T | C | missense | 1 |
| 6 | 11185314 | C | A | loss-of-function | 1 |

**Clinical evidence.** Gonzalez-Mantilla et al. (2016) identified *NEDD9* as a candidate gene for developmental brain disorders through cross-disorder integration of previously published *de novo* variant datasets. Two unrelated individuals carried predicted loss-of-function variants in *NEDD9*: one individual with epilepsy from the EuroEPINOMICS-RES cohort (EuroEPINOMICS-RES Consortium et al., 2014) and another with intellectual disability/developmental delay and autism spectrum disorder from the Simons Simplex Collection (Iossifov et al., 2014). These observations provide preliminary human genetic evidence supporting involvement of *NEDD9* in neurological disease, including epilepsy. However, detailed phenotypic characterization and independent replication of a specific *NEDD9*-associated developmental and epileptic encephalopathy syndrome remain lacking.

**Model organism evidence.** Knutson et al. (2016) generated *Nedd9* knockout/lacZ knock-in mice and demonstrated pronounced hippocampal structural and behavioral abnormalities. Homozygous *Nedd9*-deficient mice exhibited impaired spatial learning and memory in the Morris water maze, including deficits in acquisition and recall of the platform location. Morphological analysis revealed extensive reductions in dendritic spine density in the dentate gyrus and CA1 regions of the hippocampus. Spine loss was progressive, with reductions of approximately 25%, 53%, and 66% at 1.5, 6, and 10 months, respectively. Despite these abnormalities, hippocampal gross morphology and measures of adult neurogenesis were largely preserved. These findings establish a direct role for *NEDD9* in hippocampal synaptic architecture and cognitive function.

Additional vertebrate studies support a role for *NEDD9* in nervous system development. Aquino et al. (2009) demonstrated that *Nedd9* is expressed in migrating neural crest progenitors in mouse and chick embryos. Knockdown of *Nedd9* in chick embryos impaired neural crest cell migration and altered cell adhesion, focal adhesion organization, and actin dynamics. These abnormalities are relevant to the development of neural crest-derived peripheral nervous system structures.

**Biological evidence.** *NEDD9* functions as an intracellular signaling scaffold linking integrin activation to pathways regulating cytoskeletal organization, cellular migration, and neuronal differentiation. Vogel et al. (2010) demonstrated that *NEDD9* is an essential downstream component of TGFβ-dependent neuronal differentiation in mouse cortical and hippocampal progenitor cells. *Nedd9* knockdown impaired the TGFβ-mediated increase in neuronal differentiation, supporting a role in the regulation of neuronal cell fate.

**Interpretation.** Previous human genetic studies identified *de novo* loss-of-function variants in individuals with epilepsy and neurodevelopmental disorders, although the available evidence remains insufficient to establish a specific clinical DEE association. Vertebrate knockout experiments demonstrate pronounced hippocampal dendritic spine loss and impaired spatial learning and memory, while additional studies support roles for *NEDD9* in neuronal differentiation, migration, and epilepsy-associated molecular responses. Although spontaneous seizures or increased seizure susceptibility have not been demonstrated in *Nedd9*-deficient animals, the direct neurological and cognitive phenotypes provide strong vertebrate evidence. Therefore, we designated ***NEDD9* as a Tier 2 gene for association with DEE**.

### Candidate associations with DEE (NDD-guided independent filtering)

#### *CHD7*

**Description.** *CHD7* encodes chromodomain helicase DNA-binding protein 7, an ATP-dependent chromatin remodeler involved in transcriptional regulation and embryonic development. Heterozygous pathogenic variants cause *CHD7* disorder, including CHARGE syndrome.

**Clinical evidence.** Shellhaas et al. (2017) investigated neonatal epilepsies in a prospective multicenter cohort of 611 newborns with seizures. Among 35 infants classified as having neonatal epileptic encephalopathy, one carried a *CHD7* variant identified through clinical genetic testing. This observation provides direct evidence of *CHD7* involvement in an individual presenting within an epileptic encephalopathy cohort, although detailed variant-specific electroclinical characterization was not reported.

A subsequent retrospective study of 30 individuals with *CHD7* variants identified nonlesional focal epilepsy in one patient (3.3%; Kim et al., 2022). This considerably lower frequency highlights the variability in reported seizure prevalence and suggests that epilepsy is not necessarily a prominent manifestation across all *CHD7*-related disease presentations.

Together, these observations establish epilepsy as a recognized secondary manifestation of *CHD7*-related disease, including at least one genetically characterized individual ascertained through a neonatal epileptic encephalopathy cohort. However, the available literature does not establish a consistent *CHD7*-specific developmental and epileptic encephalopathy syndrome, and evidence that epileptic activity independently contributes to developmental impairment remains limited.

**Model organism evidence.** Jamadagni et al. (2021) generated a homozygous *chd7* loss-of-function zebrafish model and demonstrated abnormalities in inhibitory neuronal development and seizure susceptibility. Mutant larvae exhibited reduced numbers and abnormal positioning of GABAergic neurons in the developing brain, accompanied by spontaneous behavioral hyperactivity.

To investigate epileptic susceptibility, the authors exposed mutant and wild-type larvae to pentylenetetrazol (PTZ), a GABA-A receptor antagonist commonly used to induce seizures in vertebrate epilepsy models. *CHD7*-deficient fish exhibited an earlier onset and greater severity of PTZ-induced seizure-like activity compared with wild-type controls.

Pharmacological activation of GABA-A or GABA-B receptors using muscimol or baclofen rescued the spontaneous hyperactivity phenotype, providing functional support for impaired inhibitory signaling as an important contributor to the neurological abnormalities.

These experiments establish a direct connection between *CHD7* deficiency, impaired GABAergic neuronal development, and increased seizure susceptibility in a vertebrate model. However, spontaneous seizures were not demonstrated, and the experiments used homozygous rather than heterozygous disruption.

**Biological evidence.** *CHD7* is an ATP-dependent chromatin remodeler that regulates developmental gene expression programs, including those required for neuronal differentiation and inhibitory circuit formation.

Jamadagni et al. (2021) demonstrated that *CHD7* directly regulates expression of *paqr3b*, whose downregulation in *chd7*-deficient zebrafish results in increased MAPK/ERK signaling and abnormal GABAergic neuronal development. Overexpression of *paqr3b* partially rescued the reduction in GABAergic neurons and restored ERK phosphorylation toward wild-type levels. The authors also identified dysregulated MAPK/ERK signaling in *CHD7*-mutant human cells.

These findings provide a mechanistic explanation for altered inhibitory neuronal development and increased seizure susceptibility following *CHD7* disruption. In particular, deficits in GABAergic neuronal populations may perturb the balance between excitatory and inhibitory signaling in developing neural circuits.

**Interpretation.** Although a distinct *CHD7*-associated developmental and epileptic encephalopathy syndrome has not been clearly delineated, the combination of direct clinical epilepsy observations and seizure-relevant vertebrate experimental findings supports epilepsy as a secondary manifestation of *CHD7*-related disease. Therefore, we designated ***CHD7* as a Tier 2 gene for association with DEE**, while recognizing that the evidence more firmly establishes epilepsy susceptibility than an epilepsy-driven developmental encephalopathy.

#### *FBN1*

**Description.** *FBN1* encodes fibrillin-1, an extracellular matrix glycoprotein involved in microfibril assembly and regulation of TGF-β signaling. Heterozygous pathogenic variants cause Marfan syndrome and related connective tissue disorders.

**Clinical evidence.** None identified.

**Model organism evidence.** None identified.

**Biological evidence.** Experimental studies of *Fbn1*-mutant mice demonstrate abnormalities affecting cerebral tissues. In mice carrying the heterozygous *Fbn1* p.Cys1041Gly variant, increased apoptosis was observed in cortical neurons, particularly in female animals, suggesting that fibrillin-1 dysfunction can affect neuronal survival (Esfandiarei et al., 2024).

Additional studies of the same Marfan syndrome mouse model identified cerebral microvascular abnormalities, altered blood–brain barrier integrity, and neuroinflammation. These abnormalities were associated with dysregulation of extracellular matrix organization and TGF-β signaling. *Fbn1*-mutant mice also exhibited increased neuronal injury and behavioral impairment following experimentally induced cerebral ischemia (Manich et al., 2025).

Fibrillin-1 regulates the organization of extracellular microfibrils and the extracellular availability of TGF-β, a signaling molecule involved in neural development, neuronal survival, and neuroinflammatory responses (Chaudhry et al., 2007). Disruption of these processes provides a possible mechanism for altered neurological vulnerability in *FBN1*-related disease.

**Interpretation.** Experimental studies demonstrate cortical neuronal apoptosis, neurovascular abnormalities, and altered neuroinflammatory responses in *Fbn1*-mutant mice, providing biological plausibility for neurological involvement. Therefore, we designated ***FBN1* as a Tier 3 gene for association with DEE**, based on limited biological evidence rather than direct clinical or epilepsy-specific model-organism support.

#### *KDM3B*

**Description.** *KDM3B* encodes lysine demethylase 3B, a chromatin-associated enzyme involved in histone H3 lysine 9 demethylation and transcriptional regulation. Heterozygous pathogenic variants cause Diets-Jongmans syndrome, an autosomal dominant neurodevelopmental disorder.

**Clinical evidence.** Diets et al. (2019) characterized 17 individuals carrying pathogenic heterozygous *KDM3B* variants and reported epilepsy in three of 15 individuals with available clinical information (20%). These observations provide direct clinical evidence that epilepsy occurs in individuals with molecularly confirmed *KDM3B*-related disease.

Additional epilepsy-ascertained studies have identified pathogenic *KDM3B* variants. Mroczek et al. (2025) reported an adult patient with epilepsy, severe intellectual disability, dysmorphic features, short stature, and microcephaly carrying a pathogenic *KDM3B* frameshift variant, p.Asp377GlyfsTer102. A separate study of adult phenotypes of genetic developmental and epileptic encephalopathies identified an individual with a *KDM3B*-related diagnosis among 129 epilepsy patients (Vakrinou et al., 2025). However, this individual was classified as having no encephalopathy on adult EEG.

Miao et al. (2026) reported four additional individuals with de novo *KDM3B* variants and reviewed the published clinical spectrum. Epilepsy was documented in three of 27 patients included in their review (11.1%), although none of the four newly described individuals had epilepsy. The aggregate review includes cases from earlier publications and therefore does not constitute independent replication.

Together, these observations support epilepsy as an uncommon secondary manifestation of *KDM3B*-related disease.

**Model organism evidence.** *Kdm3b*-deficient mice exhibit several neurobehavioral abnormalities supporting a role for *KDM3B* in neuronal function.

The International Mouse Phenotyping Consortium (IMPC) identified significantly decreased acoustic prepulse inhibition in mice carrying a *Kdm3b* knockout allele. Prepulse inhibition is an established measure of sensorimotor gating, reflecting the ability of neural circuits to suppress an acoustic startle response following a preceding weaker stimulus. This phenotype provides direct evidence that *KDM3B* disruption affects neurological function, although it does not establish increased seizure susceptibility.

Additional experiments in heterozygous *Kdm3b* knockout mice demonstrated progressive retinal neuronal abnormalities (An et al., 2024). Mutant mice exhibited age-dependent loss of cone photoreceptors, increased neuronal apoptosis, and abnormal morphology of cone ribbon synapses. Although these retinal abnormalities do not directly model epilepsy, they establish a requirement for *KDM3B* in neuronal survival and synaptic maintenance.

**Biological evidence.** *KDM3B* is a histone demethylase that removes mono- and dimethylation marks from histone H3 lysine 9 (H3K9me1/2), thereby regulating chromatin organization and transcriptional activity. Experimental studies demonstrate that *KDM3B*-dependent epigenetic regulation is important for neuronal plasticity, synaptic organization, and neuronal survival.

Kim et al. (2021) demonstrated significantly increased H3K9me2 levels in cerebellar granule-cell-enriched tissue from heterozygous *Kdm3b* knockout mice. RNA sequencing identified altered expression of numerous genes, including genes associated with neuronal plasticity and synaptic function. These transcriptional abnormalities accompanied impaired cerebellar motor memory consolidation, providing a functional connection between *KDM3B*-mediated chromatin regulation and neuronal circuit plasticity.

A subsequent study (An et al., 2024) integrated transcriptomic and epigenomic analyses of *Kdm3b*-deficient mouse retinas. *KDM3B* haploinsufficiency increased H3K9me1/2 enrichment at genes involved in synapse assembly and vesicle-mediated transport, resulting in reduced expression of synaptic genes, including *Nrxn2* and *Erc2*. Conversely, altered chromatin regulation at apoptosis-associated genes contributed to increased neuronal cell death. These findings demonstrate that *KDM3B* regulates transcriptional programs required for synaptic maintenance and neuronal homeostasis.

The involvement of *KDM3B* in synaptic gene regulation and neuronal plasticity provides a biologically plausible connection to neurological dysfunction. Nevertheless, the specific mechanisms through which *KDM3B* disruption might alter neuronal excitability or promote epileptogenesis remain unresolved.

**Interpretation.** On the basis of the published human clinical observations, supported by relevant neurobehavioral and molecular experimental evidence, we designated ***KDM3B* as a Tier 1 gene for association with DEE**, with the qualification that the available clinical evidence more strongly establishes epilepsy than epileptic encephalopathy.

#### *MFN2*

**Description.** *MFN2* encodes mitofusin 2, a mitochondrial outer-membrane GTPase involved in mitochondrial fusion, mitochondrial trafficking, endoplasmic reticulum–mitochondria interactions, and mitochondrial quality control. Pathogenic *MFN2* variants predominantly cause autosomal dominant or recessive Charcot–Marie-Tooth neuropathy type 2A, although central nervous system involvement, including optic atrophy, white matter abnormalities, and severe developmental encephalopathy, has also been reported.

**Clinical evidence.** *MFN2* is an established cause of hereditary axonal neuropathy, but epilepsy is not a defining feature of its recognized clinical spectrum. Nevertheless, several reports describe epileptic manifestations in individuals carrying pathogenic *MFN2* variants.

Abati et al. (2022) examined 13 individuals from 10 families with *MFN2*-related neuropathy. Among carriers of p.Arg104Trp, one individual had epilepsia partialis continua, while two relatives exhibited lower-limb myoclonus. The latter findings are less specific for epilepsy, and the available observations do not establish a distinct *MFN2*-associated developmental and epileptic encephalopathy.

Klein et al. (2011) described complex partial seizures in an individual carrying the heterozygous *MFN2* p.Leu146Phe variant within a large family affected by hereditary neuropathy. The authors explicitly acknowledged that the seizures might be incidental.

Chevrollier et al. (2024) reported a fetus with a homozygous *MFN2* splice-altering deletion resulting in severe antenatal encephalopathy, lissencephaly, polymicrogyria, and cerebellar atrophy. Functional studies demonstrated severe mitochondrial abnormalities. This provides evidence for a role of *MFN2* in human brain development, but the recessive genotype and absence of a demonstrated epileptic phenotype limit its relevance to heterozygous de novo variants in DEE.

Overall, the available human evidence suggests that epilepsy can occur in individuals with *MFN2*-related disorders, but the number of convincing cases is insufficient to establish a reproducible *MFN2*-specific epilepsy phenotype or justify Tier 1.

**Model organism evidence.** Mouse: Ishikawa et al. (2019) generated mice expressing the human disease-associated *MFN2* p.Asp210Val mutant in forebrain neurons. Early expression caused severe neurodegeneration and premature mortality. Induction in adulthood produced progressive degeneration of the hippocampus and cerebral cortex, pronounced hyperactivity, and learning and memory impairments. These experiments directly demonstrate that neuronal *MFN2* dysfunction can produce substantial CNS and behavioral abnormalities in vivo.

Mouse: Ma et al. (2026) identified an *MFN2*-dependent mechanism linking astrocyte dysfunction to neuronal hyperexcitability. In mice exposed to chronic social defeat stress, increased astrocytic *MFN2* expression was associated with impaired mitophagy, astrocyte loss, reduced glutamate clearance, and increased hippocampal neuronal activity. Astrocyte-specific *MFN2* overexpression induced depression-like behavioral abnormalities, whereas *MFN2* knockdown reduced extracellular glutamate accumulation and normalized neuronal activity in the stress model. These findings establish a functional relationship between *MFN2* dysregulation and neuronal excitability in vivo, although spontaneous seizures or increased seizure susceptibility were not demonstrated.

Mouse: Zhou et al. (2019) developed mice expressing the human *MFN2* p.Arg94Gln variant and observed progressive neurological dysfunction, gait abnormalities, motor impairment, and axonal degeneration. Hines et al. (2023) independently described a recessive *Mfn2* p.Leu643Pro mouse model with motor deficits and ataxia. These results support the neurological importance of *MFN2* but do not directly establish an epilepsy phenotype.

Dog: Fyfe et al. (2011) identified a recessive *MFN2* deletion associated with fetal-onset neuroaxonal dystrophy. Affected animals exhibited severe abnormalities of CNS development, including cerebellar hypoplasia, degeneration of cerebellar neurons, and widespread axonal pathology in the brainstem and spinal cord. This provides additional vertebrate evidence of severe CNS consequences of *MFN2* dysfunction, although seizures were not reported.

**Biological evidence**. *MFN2* regulates mitochondrial fusion, organelle distribution, and mitochondrial quality control, processes essential for maintaining neuronal energy metabolism and synaptic function. Perturbation of *MFN2* can disrupt mitochondrial morphology, axonal mitochondrial transport, and neuronal survival.

Experimental studies have demonstrated that *MFN2* dysregulation alters astrocytic glutamate clearance and neuronal excitability through mitochondrial and mitophagy-dependent mechanisms (Ma et al., 2026). These findings provide a plausible link to epileptogenesis, although a direct causal role for pathogenic *MFN2* variants in seizure generation has not been established.

**Interpretation**. Vertebrate models demonstrate substantial CNS abnormalities following *MFN2* perturbation, including forebrain neurodegeneration, behavioral dysfunction, and, importantly, *MFN2*-dependent alterations in hippocampal neuronal excitability. The experimentally established effects on neuronal excitability, together with the neurological model phenotypes and limited human epilepsy observations, support designation of *MFN2* as a **Tier 2 gene for association with DEE**.

#### *SMC3*

**Description.** *SMC3* encodes structural maintenance of chromosomes protein 3, an essential component of the cohesin complex, which regulates sister chromatid cohesion, DNA repair, chromatin architecture, and gene transcription. Heterozygous pathogenic *SMC3* variants cause Cornelia de Lange syndrome type 3 (CdLS3), a neurodevelopmental disorder characterized by intellectual disability, developmental delay, growth impairment, microcephaly, and variable congenital abnormalities. Missense variants and in-frame indels typically cause CdLS-like phenotypes, whereas heterozygous loss-of-function variants have been associated with milder and variably penetrant developmental abnormalities (Gil-Rodríguez et al., 2015; Ansari et al., 2024).

**Clinical evidence.** Gil-Rodríguez et al. (2015) described 16 individuals carrying heterozygous *SMC3* variants associated with CdLS-like neurodevelopmental phenotypes. Seizures were reported in 3 of 12 individuals with available seizure information (25%). The cohort included predominantly missense variants and in-frame insertions/deletions, with most variants confirmed to have arisen *de novo*. Other neurological manifestations included intellectual disability, microcephaly, and structural CNS abnormalities, including corpus callosum abnormalities and a porencephalic cyst.

Ansari et al. (2024) subsequently described 14 individuals with heterozygous predicted loss-of-function *SMC3* variants. One individual carrying the *de novo* nonsense variant p.Arg967Ter had seizures, while another individual with a multigene deletion encompassing *SMC3* experienced a febrile seizure and had mild ventricular abnormalities on brain MRI. The latter observation is less specific because the deletion also involved *ATRNL1* and the seizure was isolated. Nevertheless, the nonsense-variant case provides additional evidence that epileptic manifestations are not necessarily restricted to *SMC3* missense or in-frame variants.

Seizures are also recognized within the broader Cornelia de Lange syndrome spectrum, but the most clearly established cohesin-related developmental and epileptic encephalopathy is associated with *SMC1A* loss-of-function variants. *SMC3* has not been established as an equivalent monogenic DEE syndrome. The available clinical observations support epilepsy as a recurrent, incompletely penetrant manifestation of *SMC3*-related neurodevelopmental disease.

**Model organism evidence.** Fujita et al. (2017) generated heterozygous *Smc3* knockout mice and demonstrated abnormalities in cortical neuronal development and behavior. *Smc3* heterozygous mice exhibited increased dendritic arbor complexity, altered dendritic spine morphology, reduced mature mushroom-type spine density, and impaired postsynaptic organization. These abnormalities were accompanied by increased anxiety-related behavior. Neuron-specific heterozygous deletion reproduced the dendritic abnormalities, supporting a neuronal cell-autonomous contribution. Conditional homozygous deletion in neural progenitors caused ventricular enlargement, while neuron-specific homozygous knockout resulted in growth retardation and premature death.

A more recent study using inducible *Smc3* deletion in adult forebrain excitatory neurons demonstrated sex-dependent changes in anxiety-like behavior and progressive self-injurious behavior in both sexes (Saleev et al., 2025). These findings independently support an essential role for *SMC3* in neuronal function and behavior after development.

**Biological evidence.** *SMC3* is a core component of the cohesin complex, which controls three-dimensional chromatin organization and developmental gene expression. Cohesin regulates neuronal differentiation, dendritic morphogenesis, synaptic maturation, and the transcriptional programs necessary for neuronal circuit formation.

In *Smc3* heterozygous mice, reduced cohesin dosage alters cortical transcriptional programs and impairs dendritic spine and postsynaptic development (Fujita et al., 2017). These abnormalities establish a biologically plausible connection between *SMC3* dysfunction and altered neuronal network activity. Functional studies of disease-associated *SMC3* missense variants have also demonstrated altered cohesin-DNA interactions, consistent with disruption of chromatin organization and gene regulation (Revenkova et al., 2009).

The relationship between cohesin dysfunction and epilepsy is further supported by the established association between *SMC1A* loss-of-function variants and developmental and epileptic encephalopathy. However, this evidence is indirect for *SMC3*, and the pathogenic mechanisms of *SMC1A*-associated DEE cannot automatically be generalized to *SMC3*.

**Interpretation.** Published clinical evidence documents seizures in multiple individuals carrying pathogenic *SMC3* variants, including 3 of 12 phenotyped individuals in an established CdLS3 case series and an additional individual with a de novo truncating variant. These observations provide direct phenotype-relevant human evidence for an association between *SMC3* dysfunction and epilepsy. Vertebrate models independently demonstrate abnormalities in neuronal morphology, synaptic maturation, cortical development, and behavior, although no convincing seizure phenotype has been established. Thus, the available evidence supports designation of *SMC3* as a **Tier 1 gene for association with epilepsy in the context of NDD**.

#### *USP7*

**Description.** *USP7* encodes ubiquitin-specific peptidase 7, a deubiquitinating enzyme involved in protein stability, endosomal recycling, transcriptional regulation, and neuronal development. Heterozygous pathogenic variants cause Hao-Fountain syndrome, an autosomal dominant neurodevelopmental disorder characterized by developmental delay, intellectual disability, severe speech impairment, hypotonia, behavioral abnormalities, and variable neurological manifestations, including epilepsy.

**Clinical evidence.** Hao et al. (2015) initially described seven individuals with *USP7* deletions or a nonsense variant, five of whom had epilepsy. Fountain et al. (2019) expanded the clinical series to 23 individuals with heterozygous *USP7* variants, including 16 newly described cases. Seizures were reported in 10 of 22 individuals with available clinical information (45%). Epileptic manifestations occurred across different variant classes, although several individuals carried large chromosomal deletions or additional potentially relevant variants.

Wimmer et al. (2024) subsequently reported 32 additional individuals with Hao-Fountain syndrome and updated clinical information for previously described cases. In the combined cohort, seizures were documented in 23 of 57 individuals (40%). Most affected individuals responded to antiseizure medications, and the highest reported seizure frequency was 14 per year. Among ten families providing longitudinal seizure information, six reported improvement over time, whereas four reported no change. Epileptiform abnormalities were identified in three of 19 available EEG reports. These observations establish epilepsy as a recurrent manifestation of *USP7*-related disease.

**Model organism evidence.** Chen et al. (2025) generated mice with conditional *Usp7* deletion in forebrain glutamatergic neurons. These animals displayed growth abnormalities, sensorimotor deficits, impaired learning and memory, and aggressive behavior. *USP7* deficiency induced p53-dependent neuronal apoptosis and disrupted synaptic protein composition, dendritic spine morphogenesis, and RNA splicing programs. Importantly, several behavioral and synaptic abnormalities persisted after genetic suppression of p53-mediated apoptosis, indicating additional neuronal functions of *USP7*. These findings provide direct vertebrate evidence of neurological consequences of *USP7* loss, although seizures or epileptiform activity were not reported.

An independent study demonstrated that increased *USP7* expression in the developing mouse brain disrupted neuronal migration and dendritic arborization and produced autism-like behavioral abnormalities (Qiao et al., 2022). These results further establish a role for *USP7* in neuronal development but do not demonstrate epilepsy.

Song et al. (2026b) investigated *USP7* in a kainic-acid-induced mouse model of temporal lobe epilepsy. *USP7* expression was elevated in the epileptic hippocampus, and viral knockdown of *USP7* reduced seizure severity, neuronal loss, and neuroinflammation. The authors demonstrated that *USP7* stabilizes *NLRP6* through deubiquitination, promoting inflammasome activation. Overexpression of *NLRP6* reversed the protective effect of *USP7* knockdown. These results directly implicate *USP7* activity in experimental seizure regulation.

**Biological evidence.** *USP7* participates in the *MAGEL2*–*USP7*–*TRIM27* (MUST) complex, which regulates WASH-dependent endosomal actin assembly and protein recycling (Hao et al., 2015). Disruption of this pathway provides a mechanistic explanation for aspects of Hao-Fountain syndrome. *USP7* also regulates neuronal connectivity through stabilization of the RNA-splicing factor *PPIL4*. Loss of *USP7* disrupts splicing of synaptic genes, changes synaptic protein abundance, and impairs dendritic spine development (Chen et al., 2025).

**Interpretation.** Published clinical evidence establishes epilepsy as a recurrent manifestation of *USP7*-related Hao-Fountain syndrome, with seizures reported in approximately 40% of affected individuals. This represents substantial direct clinical evidence for an association between *USP7* dysfunction and epilepsy. Vertebrate models independently demonstrate neurological, behavioral, and synaptic abnormalities, while a recent experimental epilepsy study identifies *USP7*-dependent regulation of seizure severity. Nevertheless, the predominantly treatable seizures and absence of convincing epilepsy-associated developmental deterioration do not establish *USP7* as a specific cause of developmental and epileptic encephalopathy. Overall, the available clinical evidence supports designation of *USP7* as a **Tier 1 gene for association with epilepsy in the context of NDD**, without establishing an independent *USP7*-associated DEE syndrome.
