## Supplementary material for "Trio meta-analysis finds disease genes and quantifies diagnostic evidence": Suppl Text S2

### Supplementary Text S2: ASCEND algorithm


Mikhail A. Moldovan[1,2] and Shamil R. Sunyaev[1,2]

[1]Department of Biomedical Informatics, Harvard Medical School, Boston, MA, USA
[2]Broad Institute of MIT and Harvard, Cambridge, MA, USA


#### Contents



| | | |
|---|---|---|
| **1** | **Problem statement** | **2** |
| **2** | **Enrichment statistics** | **2** |
| 2.1 | Mutational expectation | 2 |
| 2.2 | Aggregation of variants | 3 |
| 2.3 | Loss-of-function variants | 4 |
| 2.4 | Missense variants | 6 |
| **3** | **Missense clustering statistic** | **9** |
| **4** | **$P$-value combination and false discovery control** | **15** |
| 4.1 | Discrete-case Fisher combination | 16 |
| 4.2 | Weighted FDR procedure | 17 |
| 4.3 | Censored Benjamini-Hochberg procedure. | 18 |
| **5** | **Deviations from ASCEND model assumptions** | **19** |
| 5.1 | Discreteness of mutational targets | 19 |
| 5.2 | Mutation rate model misspecification | 20 |
| 5.3 | Batch effects and non-uniform quality of variant calling | 21 |
| 5.3.1 | Variant-specific inclusion probabilities | 21 |
| 5.3.2 | Cohort-specific inclusion probabilities | 22 |
| 5.3.3 | Region-specific inclusion probabilities | 23 |
| 5.3.4 | Non-uniform inclusion probabilities and the missense clustering statistic | 24 |
| 5.4 | Duplicate samples | 24 |
| 5.5 | Empirical assessment of null model assumptions | 25 |
| **6** | **Calibration on simulated and population variants** | **26** |
| **7** | **Cross-condition *de novo* enrichment** | **26** |
| 7.1 | Correlation of gene-level *de novo* signals | 26 |
| 7.2 | Independent filtering for cross-condition discovery | 28 |
| **8** | **Implementation, runtimes and system requirements** | **28** |

### 1 Problem statement

In cohorts of parent-child trios ascertained for pediatric disease, ascertainment by disease provides the signal that can be leveraged to discover genetic components of disease. Let $D$ denote the presence of the phenotype and let $v$ denote the presence of a variant. If $v$ increases disease risk, so that $\mathbb{P}(D \mid v) > \mathbb{P}(D)$, then Bayes' theorem gives

$$1 < \frac{\mathbb{P}(D \mid v)}{\mathbb{P}(D)} = \frac{\mathbb{P}(v \mid D)}{\mathbb{P}(v)}. \tag{S2.1}$$

Consequently, association tests in disease-ascertained cohorts should compare, explicitly or implicitly, the probability of observing $v$ among affected individuals, $\mathbb{P}(v \mid D)$, with its baseline probability, $\mathbb{P}(v)$. For rare inherited variants, estimating this baseline probability (variant frequency) is often the limiting step. *De novo* variants provide a useful exception: their baseline probabilities can be estimated directly from mutation rate [1]. Thus, for a *de novo* variant, $\mathbb{P}(v)$ is given by a mutational expectation, and the uncertainty in this expectation is typically much lower than the uncertainty in the observed variant counts [2]. Comparison to mutational expectation therefore provides a natural framework for association testing in the ultra-rare variant space.

An alternative is to compare $\mathbb{P}(v \mid D)$ with $\mathbb{P}(v \mid D^c)$, where $D^c$ denotes the complement of $D$, as in a case-control design. If $v$ is enriched among affected individuals, so that $\mathbb{P}(v \mid D) > \mathbb{P}(v \mid D^c)$, then the population baseline is a mixture of the case and control probabilities,

$$\mathbb{P}(v) = \mathbb{P}(v \mid D)\mathbb{P}(D) + \mathbb{P}(v \mid D^c)\{1 - \mathbb{P}(D)\}, \tag{S2.2}$$

and therefore

$$1 < \frac{\mathbb{P}(v \mid D)}{\mathbb{P}(v)} = \frac{\mathbb{P}(v \mid D)}{\mathbb{P}(v \mid D)\mathbb{P}(D) + \mathbb{P}(v \mid D^c)\{1 - \mathbb{P}(D)\}} < \frac{\mathbb{P}(v \mid D)}{\mathbb{P}(v \mid D^c)}. \tag{S2.3}$$

Although the case-control contrast is therefore larger in expectation, estimating $\mathbb{P}(v \mid D^c)$ for rare variants requires very large control cohorts. For *de novo* variants, direct comparison of observed disease-ascertained counts with mutation rate expectation is often more stable and interpretable than comparison with empirical control frequencies.

Below, we describe the Association Statistics for Clustering and ENrichment of De novo variants (ASCEND) statistical framework. We first define cohort-scaled gene-level mutational expectations weighted by the counts of synonymous *de novo* variants. We then derive the tests used by the method: an exact Poisson test for loss-of-function enrichment, an Irwin–Hall–Poisson statistic that jointly captures missense enrichment and functionality scores of the observed variants, and a mutation-rate-scaled clustering statistic to detect highly localized missense signals suggestive of gain of function. Next, we describe how the resulting $P$ values are combined into gene-level association statistics and how weighted and censored false-discovery procedures are used to incorporate external constraint information and remove genes with evidence of mutation rate misspecification. Finally, we describe cross-condition analyses, including estimation of shared *de novo* enrichment between cohorts and independent filtering for cross-condition gene discovery, followed by implementation details and runtime considerations.

### 2 Enrichment statistics

#### 2.1 Mutational expectation

Per-site mutation rate models, including the Roulette model used here, provide estimates of baseline mutation rate for all possible SNV *de novo* variants [3]. These estimates must be calibrated within each cohort because cohorts differ in size, distribution of parental ages, sequencing coverage, and variant calling sensitivity [4]. We therefore scale mutation rates using synonymous *de novo* variants, which provide an approximately neutral (non-ascertained) class of mutations subject to the same cohort-level technical and demographic effects as functional variants.

Let $\mu_v^*$ denote the unscaled mutation rate estimate of variant $v$, and let $\mathcal{V}_{\text{syn}}$ denote the set of all admissible synonymous variants. For a cohort with $n_{\text{syn}}$ observed synonymous *de novo* variants, we define the cohort-specific scaled mutational expectation for variant $v$ as

$$\mu_v := n_{\text{syn}} \frac{\mu_v^*}{\sum_{v' \in \mathcal{V}_{\text{syn}}} \mu_{v'}^*}. \tag{S2.4}$$

Thus, by construction, the total expected number of synonymous variants after scaling equals the observed synonymous count,

$$\sum_{v \in \mathcal{V}_{\text{syn}}} \mu_v \equiv n_{\text{syn}}.$$

This calibration places observed and expected mutation counts on the same cohort-specific scale, allowing direct comparison across functional classes while accounting for potential confounding factors. Although the discreteness of $n_{\text{syn}}$ is expected to introduce some uncertainty into the scaling procedure, $n_{\text{syn}}$ is large in all analyzed cohorts, making this contribution negligible relative to sampling variation in per-gene variant counts discussed below.

**Frameshift mutation rate.** Scaling of coding indel mutation rates is complicated by the absence of an approximately neutral class of variants analogous to synonymous SNVs. However, frameshift indels and predicted loss-of-function (pLoF) SNVs may be assumed to exhibit similar genome-wide enrichment due to disease ascertainment, given their similar functional consequences. Under this assumption, the ratio of their observed counts provides an estimate of the ratio of their baseline mutational expectations. Because the mutational expectation for pLoF SNVs is already calibrated using synonymous variants, this ratio allows us to place the frameshift indel mutational expectation on the same cohort-specific scale.

Some existing approaches approximate the gene-level frameshift mutation rate as proportional to the mutation rate of nonsense SNVs [5], [6] [7]. However, the latter is strongly influenced by the number of mutable CpG dinucleotides and the codon composition of a gene, which may introduce substantial variation, particularly among shorter genes. These sources of variation do not have direct counterparts in indel mutagenesis. An alternative is to use synonymous or missense mutational targets, for which the relative contribution of individual CpG sites is expected to be smaller. Here, we adopt a simpler zeroth-order approximation, assuming that the frameshift mutation rate is proportional to the number of coding positions in a gene.

Let $L_g$ denote the number of coding positions in gene $g$, and let $n_{\text{FS}}$ and $n_{\text{pLoF SNV}}$ denote the genome-wide observed counts of frameshift indels and pLoF SNVs, respectively. The cohort-scaled frameshift mutational expectation for gene $g$ is then given by

$$\lambda_{g,\text{FS}} := \frac{L_g}{\sum_{g'} L_{g'}} \frac{n_{\text{FS}}}{n_{\text{pLoF SNV}}} \sum_{v \in \mathcal{V}_{\text{pLoF SNV}}} \mu_v. \tag{S2.5}$$

Thus, the genome-wide frameshift mutational expectation is calibrated separately for each cohort, while its distribution across genes is approximated using coding sequence length.

#### 2.2 Aggregation of variants

Testing for disease association at the level of individual variants is poorly powered because most possible *de novo* variants are never observed, and the multiple-testing burden is enormous. Power can be increased by aggregating functionally related variants, for example those within the same gene [5]. Gene-level aggregation improves inference in three ways:

- it reduces the effective number of tests from the number of possible coding SNVs ($\sim 10^8$) to the number of tested genes ($\sim 2 \times 10^4$);
- it increases the number of observed variants contributing to each test statistic (signal uncertainty reduction);
- it reduces uncertainty in the mutational expectation by aggregating mutation rate estimates across many sites (null uncertainty reduction).

Let $\mathcal{V}_g$ denote a set of variants in gene $g$ to be analyzed jointly, such as all loss-of-function variants or all missense variants satisfying a certain criterion. Because the probability of observing any particular *de novo* variant is small, the expected number of variants from $\mathcal{V}_g$ in the cohort is well approximated by the sum of the cohort-scaled mutational expectations,

$$\lambda_g = \sum_{v \in \mathcal{V}_g} \mu_v. \tag{S2.6}$$

Under the null model of no disease ascertainment for variants in $\mathcal{V}_g$, the observed count $K_g$ is modeled as

$$K_g \sim \text{Pois}(\lambda_g). \tag{S2.7}$$

This Poisson approximation follows from the rarity of specific *de novo* mutations in a given individual and the additivity of independent mutation rates across sites. Below, we use this result repeatedly, with different choices of $\mathcal{V}_g$ corresponding to distinct functional classes.

**Distribution of mutation counts under Roulette mutation rates.** The Poisson null in Eq. S2.7 assumes that a mutation rate model accurately captures aggregate mutation rate of the tested variant set. In our recent study [4], we showed that although Roulette exhibits slight overdispersion at the level of individual sites, aggregation across genes substantially reduces this effect. Specifically, when synonymous *de novo* mutation counts were pooled by gene in the trio cohort reported by Kaplanis et al. [6], we detected no significant deviation from the Poisson expectation across the tests considered (see Fig. 3a and related discussion in [4]). These results support the use of a Poisson null for gene-level aggregation of Roulette mutation rate estimates.

#### 2.3 Loss-of-function variants

ASCEND does not aggregate all coding variants within a gene into a single test. Instead, it treats loss-of-function (LoF) and missense variants as distinct sources of evidence, which are combined at the final stage at the level of P-values. Predicted LoF (pLoF) variants may be assumed functionally homogeneous, motivating a direct enrichment test against mutational expectation. Below, we introduce a model where this assumption is relaxed.

Let $\mathcal{V}_{g,\mathrm{LoF}}$ denote the set of predicted LoF variants in gene $g$, and let

$$\lambda_{g,\mathrm{LoF}} = \sum_{v \in \mathcal{V}_{g,\mathrm{LoF}}} \mu_v \tag{S2.8}$$

be the cohort-scaled mutational expectation for LoF variants in $g$. If $K_{g,\mathrm{LoF}}$ denotes the observed LoF count, then under the null model of no disease ascertainment,

$$K_{g,\mathrm{LoF}} \sim \mathrm{Pois}(\lambda_{g,\mathrm{LoF}}). \tag{S2.9}$$

ASCEND therefore computes the one-sided exact Poisson enrichment P value

$$P_{g,\mathrm{LoF}} = \mathbb{P}\left\{X \geq K_{g,\mathrm{LoF}} \mid X \sim \mathrm{Pois}(\lambda_{g,\mathrm{LoF}})\right\} = 1 - F_{\mathrm{Pois}}\left(K_{g,\mathrm{LoF}} - 1 \mid \lambda_{g,\mathrm{LoF}}\right), \tag{S2.10}$$

where $F_{\mathrm{Pois}}(\cdot \mid \lambda)$ denotes the CDF of a Poisson random variable with mean $\lambda$.

**Aggregation of SNV and Frameshift indel variants.** Frameshift indels are incorporated into the LoF enrichment statistic by summing the observed frameshift indel and pLoF SNV counts. The corresponding Poisson expectation is obtained by summing their cohort-scaled mutational expectations, as defined in Section 2.1.

**Misannotation of LoF variants.** Predicted LoF annotations are imperfect, and some annotated LoF variants may not trigger NMD resulting in functional consequences potentially different than those of the NMD-triggering ones. This reduces power by diluting the enrichment signal. To quantify maximal signal attenuation due to this phenomenon, suppose that true disease-relevant LoF variants in a gene are enriched by a factor $1 + \kappa$, so that

$$1 + \kappa = \frac{\mathbb{P}(v \mid D)}{\mathbb{P}(v)}.$$

Now suppose that a fraction $\pi_{\mathrm{null}}$ of annotated pLoF variants have no disease-related enrichment and remain at the null rate. The expected enrichment among all annotated pLoF variants is then

$$(1 - \pi_{\mathrm{null}})(1 + \kappa) + \pi_{\mathrm{null}} = 1 + (1 - \pi_{\mathrm{null}})\kappa. \tag{S2.11}$$

Thus, LoF misannotation attenuates the excess enrichment parameter $\kappa$ by a factor of $1 - \pi_{\mathrm{null}}$. For example, if 10% of annotated pLoF variants are effectively non-LoF, the expected excess of variants is reduced to 90% of the hypothetical level under perfect annotation, rendering the P-value of Eq. S2.10 conservative.

**Power of the Poisson test.** The power of our LoF enrichment test depends on the significance threshold, ascertainment effect $\kappa$, cohort size, and the LoF mutational target of the gene. For power calculations, we express the LoF mutational target of gene $g$ per observed synonymous variant as $\mu_{g,\text{LoF}}$, so that

$$\lambda_{g,\text{LoF}} = n_{\text{syn}}\mu_{g,\text{LoF}}.$$

Under disease ascertainment, the expected LoF count becomes

$$(1+\kappa)\lambda_{g,\text{LoF}} = (1+\kappa)n_{\text{syn}}\mu_{g,\text{LoF}}.$$

For a fixed value of $\mu_{g,\text{LoF}}$, power is therefore determined by $n_{\text{syn}}$ and $\kappa$. Using the average LoF mutational target across genes, we computed power over a grid of $n_{\text{syn}}$ and $\kappa$ values at three significance thresholds (Supplementary Fig. S2.1). As expected, power increases with cohort size and effect size, and large cohorts can recover relatively modest enrichment effects.

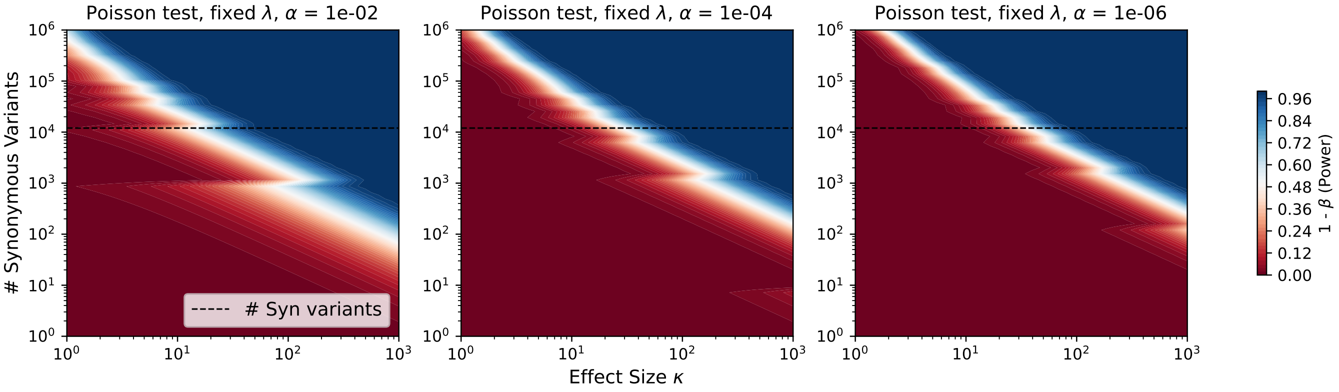


Supplementary Figure S2.1: **Power of the LoF Poisson enrichment test for a fixed LoF mutational target.** Power was computed across a grid of synonymous variant counts $n_{\text{syn}}$ and ascertainment effects $\kappa$, using the average per-gene LoF mutational target. Panels show three nominal significance thresholds. In the overall human population, the number of synonymous variants per cohort corresponds to $\sim \frac{1}{4}$ of the cohort size.

However, gene-level LoF mutational targets vary substantially along the genome. To capture this variation, we approximated the empirical distribution of $\mu_{g,\text{LoF}}$ values by an exponential distribution with mean $\bar{\mu}_{\text{LoF}}$ (Supplementary Fig. S2.2). Under this approximation, mixing a Poisson count model over the exponential distribution of mutational targets yields a negative-binomial distribution with shape parameter $r = 1$. For a fixed $n_{\text{syn}}$, let

$$\bar{\lambda}_{\text{LoF}} = n_{\text{syn}}\bar{\mu}_{\text{LoF}}.$$

The null and alternative count distributions are then approximated by negative-binomial distributions with

$$\begin{aligned}
r &= 1, \\
p_0 &= \frac{1}{1+\bar{\lambda}_{\text{LoF}}}, \\
p_1 &= \frac{1}{1+(1+\kappa)\bar{\lambda}_{\text{LoF}}},
\end{aligned}$$

where $p_0$ and $p_1$ are success probabilities under the null and alternative, respectively, using the convention in which the Negative Binomial mean is expressed as $r(1-p)/p$.

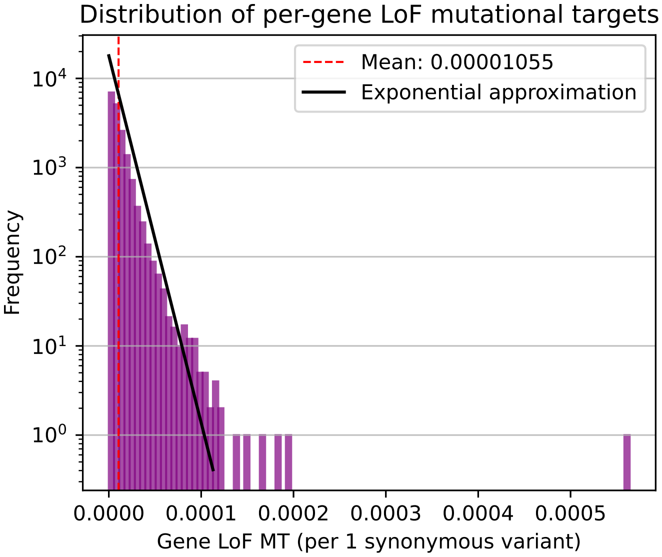


Supplementary Figure S2.2: **Distribution of per-gene LoF mutational targets.** The empirical distribution of LoF mutational targets scaled to one observed synonymous variant is shown together with a mean-matched exponential approximation.

Introducing variable gene lengths changes the picture: even when cohort sizes are substantial, shorter genes with smaller LoF mutational targets may remain underpowered for moderate values of $\kappa$ (Supplementary Fig. S2.3).

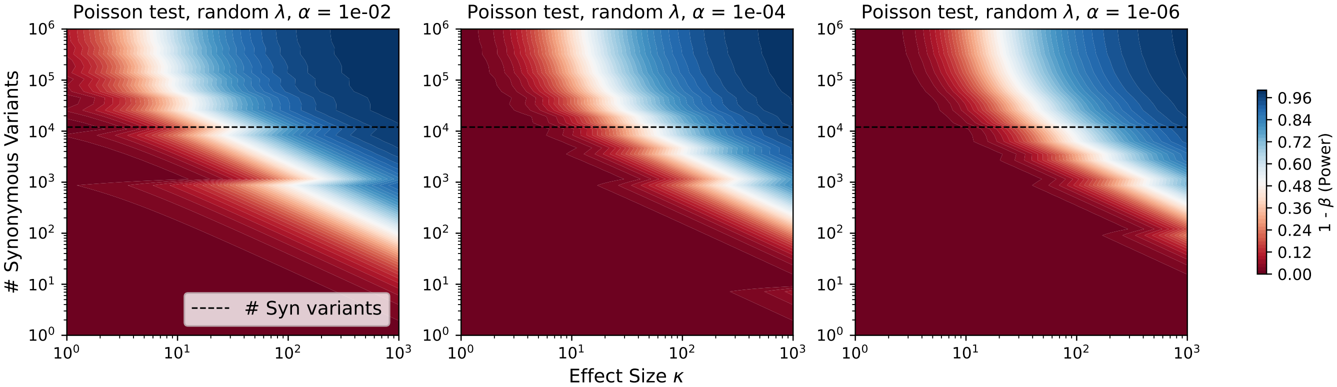


Supplementary Figure S2.3: **Average power of the LoF enrichment test accounting for variation in gene-level LoF mutational targets.** Power was computed across a grid of synonymous variant counts $n_{\text{syn}}$ and ascertainment effects $\kappa$, using an exponential approximation to the empirical distribution of per-gene LoF mutational targets from Supplementary Fig. S2.2. Compared with the fixed-target calculation, variation in gene length and mutational target size leaves a subset of shorter genes underpowered even in large cohorts.

#### 2.4 Missense variants

**Inclusion of missense pathogenicity scores.** Unlike LoF variants, missenses within the same gene are functionally heterogeneous. Numerous missense pathogenicity scores aim to capture this heterogeneity. Diagnostic missense variants are enriched among variants with stronger predicted functional effects, motivating a statistic that incorporates both missense enrichment and information contained in pathogenicity scores [6, 8–11].

Let $\mathcal{V}_{g,\text{mis}} = \{v_1, \ldots, v_M\}$ denote the set of all possible missense SNVs in gene $g$, and let $w(v)$ be a missense score defined for each $v \in \mathcal{V}_{g,\text{mis}}$. We assume that larger values of $w(v)$ correspond, on average, to stronger functional consequences. Equivalently, if $v_1$ and $v_2$ are missense variants in the same disease-associated gene and $w(v_1) > w(v_2)$, then

$$\mathbb{E}[\mathbb{P}(D \mid v_1)] \geq \mathbb{E}[\mathbb{P}(D \mid v_2)]. \tag{S2.12}$$

In practice, this assumption is expected to hold only approximately: missense scores may be less effective for specific mechanisms, such as gain-of-function effects, motivating a separate statistic (see the discussion of clustering statistic below) [12].

To place scores on a reasonable gene-specific scale, we (similar to Ref. [11]) transform each score value to a $[0, 1)$-scale. Order the variants in $\mathcal{V}_{g,\text{mis}}$ so that

$$w(v_1) \leq w(v_2) \leq \cdots \leq w(v_M).$$

For a variant $v_j$, define its mutational target as a mutation-rate-weighted score quantile:

$$x^*_{v_j} = \frac{\sum_{\ell=1}^{j-1} \mu_{v_\ell}}{\sum_{\ell=1}^{M} \mu_{v_\ell}}. \tag{S2.13}$$

This quantity corresponds to the probability that a *de novo* missense mutation in gene $g$, sampled under the mutation-rate model, has a lower score than that of the variant $v_j$. Under the null model in which observed missense variants are sampled according to mutation rate and are not enriched for higher scores, $x^*_v$ is approximately distributed as a uniform random variable on $[0, 1]$, up to discreteness of the set of possible missense variants and ties in the rounded score values (see discussion of discreteness below).

Suppose that $n$ missense *de novo* variants are observed in gene $g$ in the cohort, with corresponding mutational targets

$$X^* = \{x^*_1, \ldots, x^*_n\}.$$

The condition $n \ll N$ (where $N$ is the cohort size) ensures that, to a good approximation, no individual contributes more than one missense *de novo* variant in the same gene. Under disease ascertainment, pathogenic missense variants are expected to have larger score-based mutational targets. We therefore summarize the score distribution by

$$Y_n = \sum_{i=1}^{n} x^*_i. \tag{S2.14}$$

Under the continuous uniform approximation of $x^*_i$-s, $Y_n$ follows an Irwin–Hall distribution under the null, which is the distribution of the sum of $n$ independent $\mathcal{U}(0, 1)$ random variables with density expressed as [13, 14]

$$f_{\text{IH}}(y \mid n) = \frac{1}{(n-1)!} \sum_{k=0}^{\lfloor y \rfloor} (-1)^k \binom{n}{k} (y-k)^{n-1}, \qquad 0 \leq y \leq n. \tag{S2.15}$$

**Accounting for missense enrichment and observed score values.** The Irwin-Hall statistic tests whether the scores of the observed missense variants are shifted toward higher values, conditional on their count. However, ascertainment by disease should also increase the total number of missense variants in a gene yielding an orthogonal source of signal. We therefore combine missense burden and score values by marginalizing out the missense count.

Let

$$\lambda_{g,\text{mis}} = \sum_{v \in \mathcal{V}_{g,\text{mis}}} \mu_v \tag{S2.16}$$

denote the cohort-scaled mutational expectation for all missense variants in gene $g$. Under the null model, the missense count $M_{g,\text{mis}}$ is

$$M_{g,\text{mis}} \sim \text{Pois}(\lambda_{g,\text{mis}}).$$

Conditional on observing $i \geq 1$ missense variants, the score-sum statistic follows the Irwin–Hall approximation in Eq. S2.15. The conditional density of the score sum given at least one missense variant is therefore

$$f_0(y \mid \lambda_{g,\text{mis}}, N_{g,\text{mis}} > 0) = \frac{\sum_{i=1}^{\infty} f_{\text{IH}}(y \mid i) \mathbb{P}\{N_{g,\text{mis}} = i \mid \lambda_{g,\text{mis}}\}}{\mathbb{P}\{N_{g,\text{mis}} > 0 \mid \lambda_{g,\text{mis}}\}}. \tag{S2.17}$$

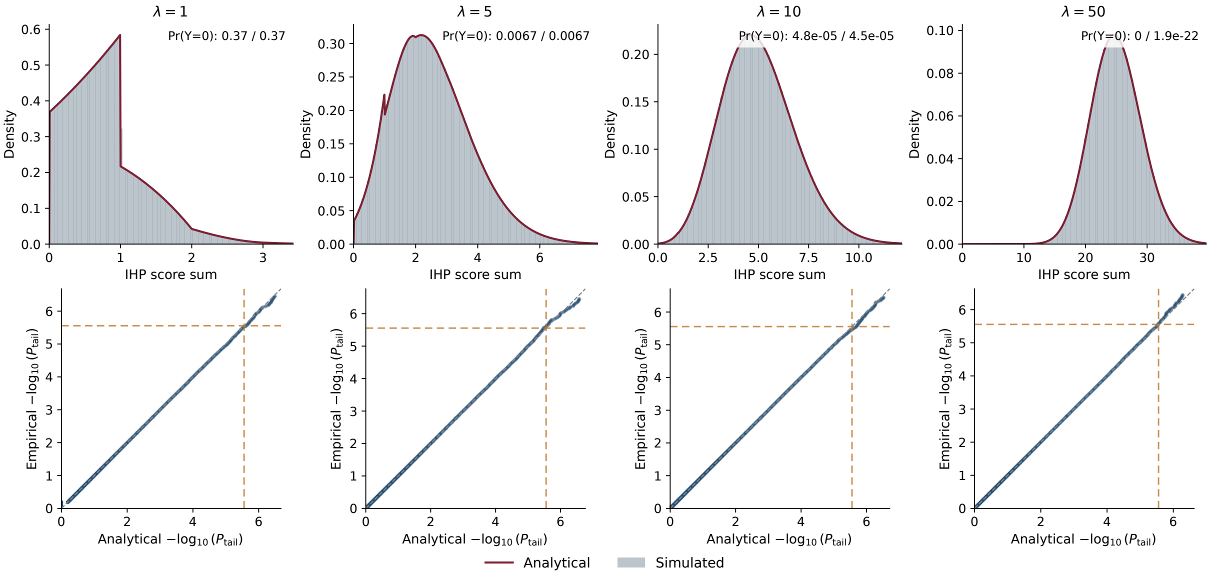


Supplementary Figure S2.4: **Irwin–Hall–Poisson null distribution.** Simulated score sums when the missense count follows Poisson($\lambda$) and each mutation contributes a uniformly distributed score, for $\lambda = 1$, 5, 10 and 50. Histograms are compared with the analytical continuous density; the probability mass at zero is shown separately. Lower panels show full-range upper-tail Q–Q plots, retaining observations with $P = 1$ and omitting only the 100 most extreme simulated ranks from display. The Q–Q panels show the complete probability range except for the 100 most extreme observations; dashed amber horizontal and vertical lines mark the ASCEND Bonferroni threshold $(0.05/17,962)$. Exact 95% binomial confidence intervals for simulated null rejection rates are reported in the accompanying CSV table.

This distribution captures the score component conditional on observing at least one missense variant, but it does not include the information contained in observing zero missense variants. We therefore define the Irwin-Hall-Poisson (IHP) null distribution by, firstly, setting the score-sum statistic to zero when no missense variants are observed:

$$Y_{\text{IHP}} = \begin{cases} 0, & N_{g,\text{mis}} = 0, \\ Y_i, & N_{g,\text{mis}} = i,\ i \geq 1, \end{cases} \tag{S2.18}$$

where $Y_i$ follows an Irwin–Hall distribution with $i$ dimensions. Secondly, we assume $\mathbb{P}(Y_{\text{IHP}} = 0) := \mathbb{P}\{N_{g,\text{mis}} = 0 \mid \lambda_{g,\text{mis}}\}$ Equivalently, the IHP distribution is a mixture with a point mass at zero and a continuous component over positive values:

$$F_{\text{IHP}}(y \mid \lambda_{g,\text{mis}}) = e^{-\lambda_{g,\text{mis}}} \mathbf{1}\{y \geq 0\} + \sum_{i=1}^{\infty} \mathbb{P}\{N_{g,\text{mis}} = i \mid \lambda_{g,\text{mis}}\} F_{\text{IH}}(y \mid i). \tag{S2.19}$$

For an observed missense score sum $\hat{Y}$, ASCEND uses

$$P_{g,\text{IHP}} = \mathbb{P}\left\{ Y_{\text{IHP}} \geq \hat{Y} \,\middle|\, \lambda_{g,\text{mis}} \right\} = 1 - F_{\text{IHP}}(\hat{Y}^{-} \mid \lambda_{g,\text{mis}}), \tag{S2.20}$$

where $F_{\text{IHP}}(\hat{Y}^{-})$ denotes the left limit of the CDF at $\hat{Y}$. By this definition, $P_{g,\text{IHP}} = 1$ when no missense variants are observed. In simulations, we confirm that the IHP distribution from S2.20 provides a proper fit to the distribution of the sum of a Poisson-distributed number of draws from 0-1 Uniform for a range of Poisson expectations, both in PDF and in CDF (Fig. S2.4).

**Power of the IHP test.** Unlike the simple Poisson enrichment test, the IHP test incorporates additional information contained in the pathogenicity scores of the observed missense variants. Its power therefore depends not only on the ascertainment effect ($\kappa$) but also on the predictive value of the score. If the score is uninformative, such

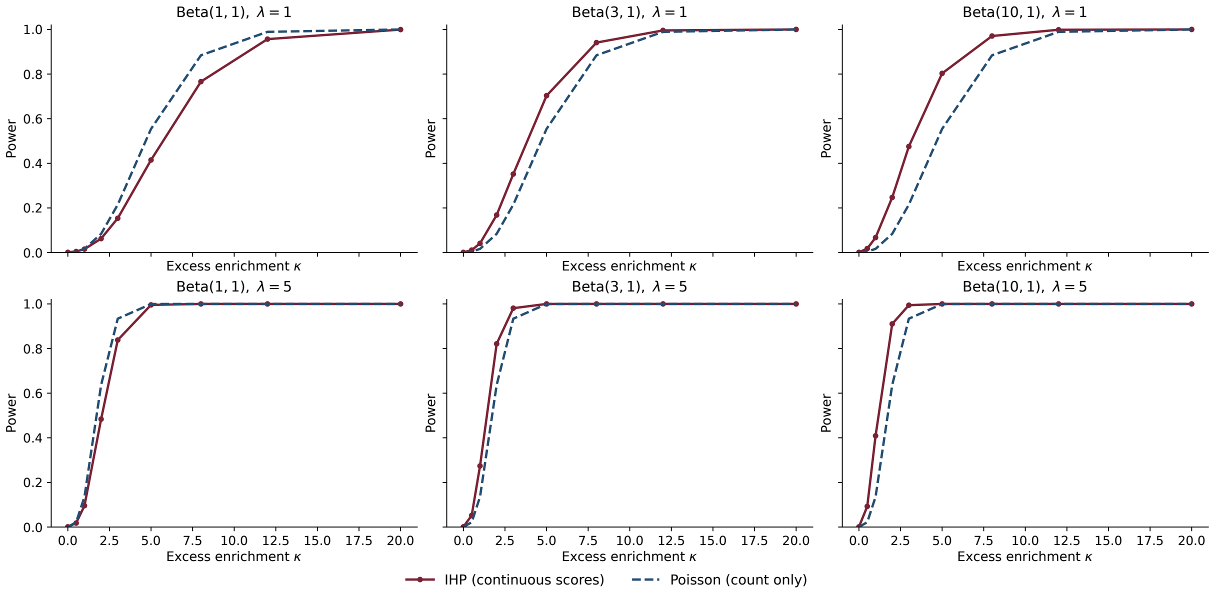


Supplementary Figure S2.5: **Power of IHP relative to count-only Poisson enrichment.** Statistical power as a function of excess pathogenic missense enrichment $\kappa$ at two null mutation expectations (rows) and three score-informativeness levels (columns), with causal scores drawn from Beta(1,1), Beta(3,1) or Beta(10,1) and background scores drawn from Uniform(0,1). IHP and count-only Poisson tests are evaluated using matched data at the same nominal per-gene significance level. Shaded regions denote approximate 95% Monte Carlo confidence intervals for IHP; Poisson power is calculated analytically.

that the mutation-rate-weighted score quantiles of pathogenic variants follow a $\mathcal{U}(0, 1)$ distribution, the IHP test is expected to be less powerful than the Poisson test due to the additional sampling variation introduced by the Irwin–Hall component of the statistic. We model the distribution of score quantiles for pathogenic variants as $\text{Beta}(\alpha, 1)$, where larger values of $\alpha$ correspond to a stronger concentration of probability mass toward higher (more deleterious) score quantiles. Under this model, we assessed the power of the IHP test relative to the Poisson enrichment test for different values of $\alpha$ and $\kappa$. We find that even for modestly informative scores ($\alpha \sim 3$), the IHP test outperforms the Poisson enrichment test (Supplementary Fig. S2.5).

### 3 Missense clustering statistic

Pathogenic missense variants often occur in localized functional regions, such as protein domains, active sites, specific parts of interaction interfaces, specific codons or even positions. This pattern is particularly relevant for gain-of-function or dominant-negative mechanisms (where we do not expect pLoF-driven signal): pathogenic variants may cluster in a small portion of the gene even when the overall missense enrichment is modest. Because current variant-level scores do not reliably predict such mechanisms, ASCEND includes a separate statistic for clustering of observed missense *de novo* variants along the sequence.

The goal of the clustering statistic is to test whether observed missense variants are closer to one another along the gene than expected by random chance under the mutation rate model. Similar clustering statistics have been used previously to identify localized missense signals in developmental disease cohorts [6, 15].

**Mutation rate as a measure of distance.** Under the null, missense *de novo* variants in a gene are sampled according to the local mutation rate. Thus, we measure distance along a gene in units of cumulative missense mutation rate (rather than physical sequence length). This maps the null distribution of *de novo* missense occurrences along the sequence to the distribution that converges to uniform if the mutation rate at any single position is disproportionately smaller than that of the entire gene gene. Below, we discuss the robustness of our results to this assumption.

At each position, we sum up the rates of all three possible missense SNVs and obtain a single position-specific mutation rate. Let the focal gene contain $M$ such ordered missense positions, indexed by genomic coordinate, and let $\mu_j$ denote the total missense mutation rate at position $j$. Define the total missense mutational target

$$\lambda_{g,\mathrm{mis}} = \sum_{j=1}^{M} \mu_j. \tag{S2.21}$$

For a missense variant observed at position $j$. And, similar to Eq. S2.13, define its cumulative mutation rate-scaled coordinate as

$$u_j = \frac{\sum_{\ell<j} \mu_\ell}{\lambda_{g,\mathrm{mis}}}. \tag{S2.22}$$

Under the null and a continuous approximation ($M \to \infty$ with $u_j \to 0, \forall j \in [1, M]$), the observed values of $u_j$ are distributed as $\mathcal{U}(0, 1)$.

Suppose that $n$ missense *de novo* variants are observed in gene $g$ such that $n \ll M_g$. Sorting the coordinates of observed variants gives

$$0 \leq u_{(1)} \leq u_{(2)} \leq \cdots \leq u_{(n)} \leq 1. \tag{S2.23}$$

These ordered coordinates define $n + 1$ spacings,

$$\Delta_1 = u_{(1)} - 0, \ldots, \Delta_j = u_{(j)} - u_{(j-1)}, \ldots, \Delta_{n+1} = 1 - u_{(n)}. \tag{S2.24}$$

Let

$$\boldsymbol{\Delta} = (\Delta_1, \ldots, \Delta_{n+1}),$$

and, because the spacings have unit sum by construction,

$$\sum_{j=1}^{n+1} \Delta_j = 1,$$

the vector $\boldsymbol{\Delta}$ lies on the $n$-dimensional simplex. Under the continuous uniform null, the spacing vector follows a symmetric Dirichlet distribution,

$$\boldsymbol{\Delta} \sim \mathrm{Dirichlet}(1, \ldots, 1). \tag{S2.25}$$

**Clustering statistic on the full set of spacings.** Under the null model, the vector of spacings $\boldsymbol{\Delta} = (\Delta_1, \ldots, \Delta_{n+1})$ is uniformly distributed on the $n$-dimensional simplex. Clustering corresponds to uneven spacings: one or more spacings become small and the point $\boldsymbol{\Delta}$ moves away from the center of the simplex. Alternatively, the volume of the simplex point corresponding to the configuration of the sample becomes small. We define our clustering statistic on the full set of spacings as negative logarithm of the volume of a given point

$$S_n = -\log\left(\prod_{j=1}^{n+1} \Delta_j\right) = -\sum_{j=1}^{n+1} \log \Delta_j. \tag{S2.26}$$

Large values of $S_n$ indicate configurations with small spacings and therefore greater concentration of observed missense variants than expected under the mutation-rate-scaled null. Because $S_n$ depends on the product of distances, it is, similar to Fisher's P-value combination, more sensitive to small amount of small distances, i.e. to highly concentrated variants. Also note that it does not distinguish between single cluster and multiple clusters, and is therefore able to detect multiple irregularities, which is biologically relevant for the cases where multiple loci may be responsible for disease presentations.

The center of the simplex is given by $\Delta_j = 1/(n + 1), \ \forall j$. Writing

$$\Delta_j = \frac{1}{n+1} + \epsilon_j, \qquad \sum_{j=1}^{n+1} \epsilon_j = 0,$$

we expand $S_n$ around it

$$S_n = (n+1)\log(n+1) + \frac{(n+1)^2}{2} \sum_{j=1}^{n+1} \epsilon_j^2 + O\left(\sum_{j=1}^{n+1} |\epsilon_j|^3\right). \tag{S2.27}$$

Thus, up to higher-order terms, $S_n$ is a monotonic function of the squared Euclidean distance from the center of the simplex. This motivates the usage of a shifted-scaled $\chi^2$ approximation with $n$ degrees of freedom.

The moments of $S_n$ can be computed from the Dirichlet distribution of the spacings. Because

$$\boldsymbol{\Delta} \sim \text{Dirichlet}(1, \ldots, 1),$$

the Laplace transform of $S_n$ is known

$$\mathbb{E}\left(e^{-tS_n}\right) = \mathbb{E}\left(\prod_{j=1}^{n+1} \Delta_j^t\right) = \frac{\Gamma(n+1)\Gamma(t+1)^{n+1}}{\Gamma((n+1)(t+1))}. \tag{S2.28}$$

Differentiating Eq. S2.28 gives

$$\mathbb{E}(S_n) = (n+1)\mathcal{H}_n^{(1)}, \tag{S2.29}$$

$$\text{Var}(S_n) = (n+1)^2\mathcal{H}_n^{(2)} - \{(n+1)^2 - (n+1)\}\frac{\pi^2}{6}, \tag{S2.30}$$

where $\mathcal{H}_n^{(r)} = \sum_{k=1}^{n} k^{-r}$ is the order-$r$ harmonic number.

Let $\nu \sim \chi_n^2$. We approximate the null distribution of $S_n$ by

$$S_n \approx a_{\text{loc}} + a_{\text{scale}}\nu, \tag{S2.31}$$

with parameters chosen by matching the first two moments:

$$a_{\text{scale}} = \sqrt{\frac{\text{Var}(S_n)}{2n}}, \tag{S2.32}$$

$$a_{\text{loc}} = \mathbb{E}(S_n) - na_{\text{scale}}. \tag{S2.33}$$

For an observed value of $S_n^*$, the corresponding clustering P value is then given by

$$P_{g,\text{clust},S} = \mathbb{P}\left\{\chi_n^2 \geq \frac{S_n^* - a_{\text{loc}}}{a_{\text{scale}}}\right\}. \tag{S2.34}$$

Simulation under the continuous uniform null showed that the shifted-scaled $\chi^2$ approximation closely matches the empirical distribution of $S_n$ across a range of values of $n$ (Supplementary Fig. S2.6).

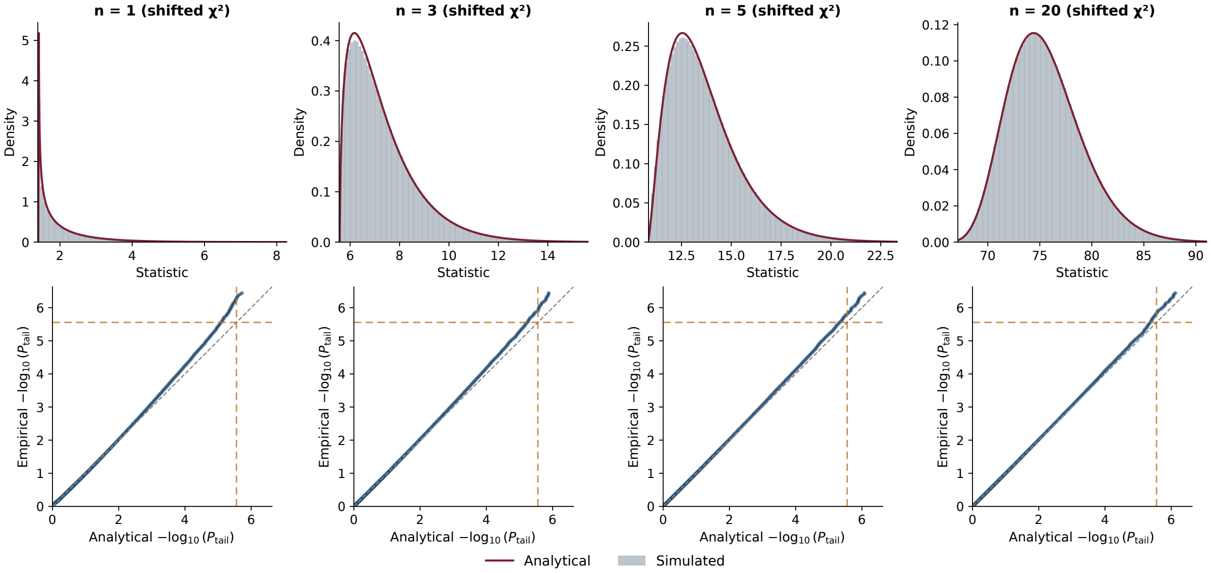


Supplementary Figure S2.6: **Null distribution of the full-spacing clustering statistic.** Simulated distributions of the negative log-product of all spacings (including terminal spacings) for $n = 1,\ 3,\ 5$ and $20$ uniformly sampled positions. Upper panels compare empirical densities with the shifted and scaled $\chi^2$ approximation obtained by matching theoretical moments. Lower panels compare empirical and theoretical upper-tail probabilities on Q–Q plots; the 100 most extreme simulated ranks are omitted from display only. The Q–Q panels show the complete probability range except for the 100 most extreme observations; dashed amber horizontal and vertical lines mark the ASCEND Bonferroni threshold (0.05/17,962).

**Clustering statistic on a restricted set of spacings.** The full-spacing statistic in Eq. S2.26 includes the distances from the start of the gene to the first observed missense variant and from the last observed missense variant to the end of the gene, namely $\Delta_1$ and $\Delta_{n+1}$. Because these terminal spacings are not expected to reflect localized functional clustering, they may introduce noise without contributing useful signal. We therefore also consider a restricted clustering statistic based only on the internal spacings. For $n \geq 2$, define

$$S'_n := -\sum_{j=2}^{n} \log \Delta_j. \tag{S2.35}$$

The mean of $S'_n$ follows directly from the marginal distribution of the Dirichlet spacings:

$$\mathbb{E}(S'_n) = (n-1)\mathcal{H}_n^{(1)}. \tag{S2.36}$$

To derive the variance, let

$$U_n := u_{(n)} - u_{(1)} \tag{S2.37}$$

denote the span of the observed missense coordinates, and define normalized internal spacings

$$\widetilde{\Delta}_j := \frac{\Delta_j}{U_n}, \qquad j = 2, \ldots, n. \tag{S2.38}$$

Then

$$S'_n = -\sum_{j=2}^{n} \log \widetilde{\Delta}_j - (n-1)\log U_n. \tag{S2.39}$$

Conditional on $U_n$, the vector

$$(\widetilde{\Delta}_2, \ldots, \widetilde{\Delta}_n)$$

is uniformly distributed on the $(n-2)$-dimensional simplex, that is,

$$(\widetilde{\Delta}_2, \ldots, \widetilde{\Delta}_n) \sim \text{Dirichlet}(1, \ldots, 1).$$

Eq. S2.30 gives:

$$\text{Var}(S'_n \mid U_n) = (n-1)^2 \mathcal{H}^{(2)}_{n-2} - \{(n-1)^2 - (n-1)\}\frac{\pi^2}{6}. \tag{S2.40}$$

Because

$$U_n \sim \text{Beta}(n-1, 2),$$

$$\text{Var}\{\log(U_n)\} = \frac{1}{(n-1)^2} + \frac{1}{n^2}. \tag{S2.41}$$

Applying the law of total variance gives

$$\begin{aligned}
\text{Var}(S'_n) &= (n-1)^2 \mathcal{H}^{(2)}_{n-2} - (n-1)(n-2)\frac{\pi^2}{6} + (n-1)^2 \left\{ \frac{1}{(n-1)^2} + \frac{1}{n^2} \right\} \\
&= (n-1)^2 \mathcal{H}^{(2)}_{n} - (n-1)(n-2)\frac{\pi^2}{6}.
\end{aligned} \tag{S2.42}$$

As with the full-spacing statistic, these moments motivate a shifted and scaled null approximation. A natural first choice is a shifted-scaled $\chi^2_{n-1}$ distribution, reflecting the $n-2$ degrees of freedom of the normalized internal spacings together with one additional degree of freedom contributed by the range $U_n$. However, in simulations this approximation exhibits a somewhat heavier right tail than the empirical null when $n$ is small, leading to potentially overly conservative P values (Supplementary Fig. S2.7).

For this reason, in the implementation of ASCEND we use the exact null distribution when $n = 2$ ($\text{Beta}(1, 2)$, same as REF [6]) and a mean- and variance-matched shifted Gamma approximation for $n \geq 3$, which provides a near-perfect fit across a wide range of $n$ values (Supplementary Fig. S2.8). For an observed value $S'^{*}_n$, the restricted-spacing clustering P value is computed as

$$P_{g,\text{clust},S'} = 1 - F_{S'_n}(S'^{*}_n), \tag{S2.43}$$

where $F_{S'_n}$ denotes the fitted null CDF of $S'_n$ for the corresponding value of $n$.

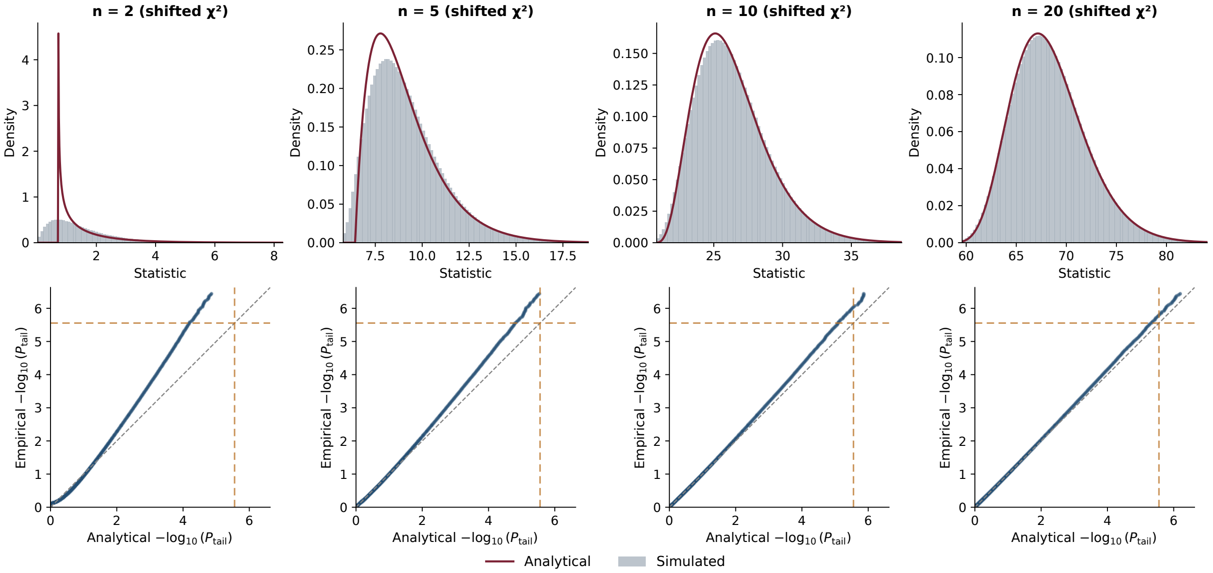


Supplementary Figure S2.7: **Shifted-scaled $\chi^2$ approximation for the restricted-spacing clustering statistic.** Simulated values of the restricted statistic $S'_n = -\sum_{j=2}^{n} \log \Delta_j$ under the continuous uniform null are compared with a shifted-scaled $\chi^2_{n-1}$ approximation.

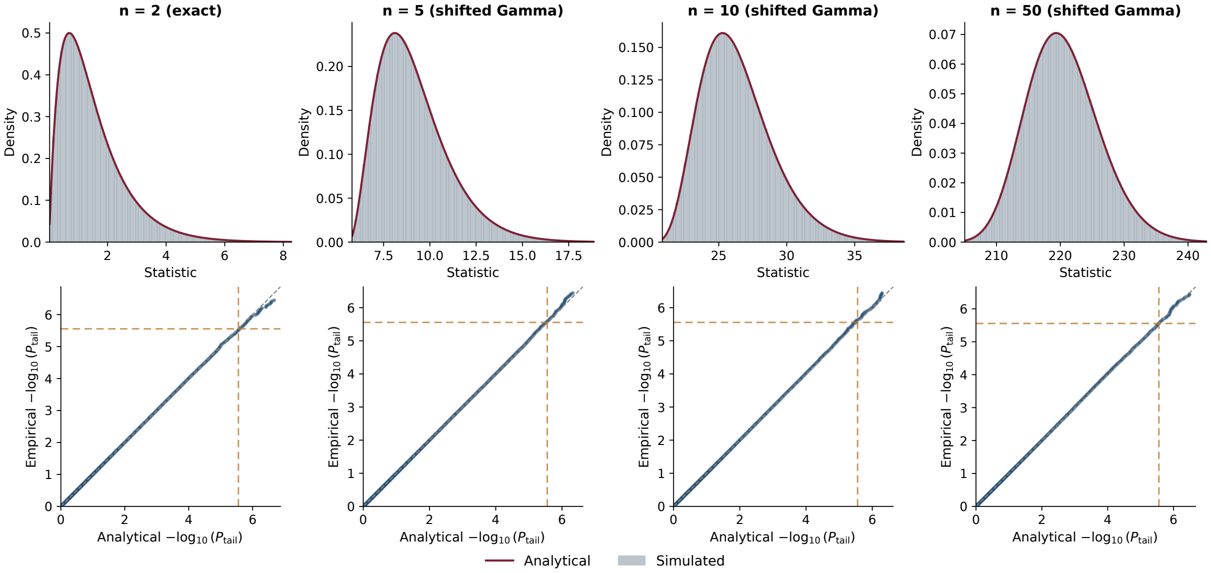


Supplementary Figure S2.8: **Null approximation for the restricted-spacing clustering statistic used in ASCEND.** Simulated values of $S'_n = -\sum_{j=2}^{n} \log \Delta_j$ under the continuous uniform null are compared with the derived null approximation: the exact transformed-Beta distribution for $n = 2$ and a mean- and variance-matched shifted Gamma approximation for $n \geq 3$.

**Continuity correction.** The derivation above treats observed missense mutations as draws from a continuous $[0, 1]$ chunk. In the observed data, however, mutations occur at discrete positions with unequal mutation rates, and multiple distinct SNVs may occur at the same position. We therefore use a continuity correction that maps each discrete mutation rate bin to one or more virtual (continuous) coordinates inside the bin.

Let $\mu_j$ denote the total missense mutation rate at ordered position $j$, after summing over all possible missense SNVs at that position, and let

$$\lambda_{g,\text{mis}} = \sum_{j=1}^{M} \mu_j$$

be the total missense mutational target of gene $g$. If position $j$ contains $k_j$ observed missense *de novo* variants, we divide its mutation rate interval into $k_j + 1$ equal subintervals and place the observed variants at the internal breakpoints (with arbitrary ordering). Thus, for $r = 1, \ldots, k_j$, the $r$th observed variant at position $j$ is assigned the coordinate

$$\widetilde{u}_{j,r} = \frac{\sum_{\ell<j} \mu_\ell + \frac{r}{k_j+1} \mu_j}{\lambda_{g,\text{mis}}}. \tag{S2.44}$$

When $k_j = 1$, this reduces to the midpoint correction

$$\widetilde{u}_{j,1} = \frac{\sum_{\ell<j} \mu_\ell + \mu_j/2}{\lambda_{g,\text{mis}}}.$$

When multiple variants occur at the same position, their pairwise distances are therefore nonzero; adjacent virtual coordinates within position $j$ are separated by

$$\frac{\mu_j}{(k_j + 1)\lambda_{g,\text{mis}}}. \tag{S2.45}$$

After assigning these tie-corrected coordinates, we sort all observed coordinates and compute spacings as in Eq. S2.24. Because the virtual coordinates in Eq. S2.44 give the largest possible value of our spacing-product statistic, this correction is expected to render the resulting analysis conservative. We examine the implications of this effect below.

**Power of the clustering test.** To evaluate the power of the clustering statistic, we considered a simple mixture model for missense positions on the mutation-rate-scaled interval $[0, 1]$. With probability $1 - p$, a missense variant is sampled from the null distribution $\mathcal{U}(0, 1)$. With probability $p$, it is sampled from a localized cluster,

$$\mathcal{U}\left(\frac{1-r}{2}, \frac{1+r}{2}\right).$$

Here, $r \in (0, 1]$ denotes the diameter of the cluster and $p \in [0, 1]$ denotes the probability that an observed missense variant is drawn from the clustered component. Smaller values of $r$ therefore correspond to tighter clustering, whereas larger values of $p$ correspond to stronger enrichment of clustered missense variants.

Power was estimated over a $100 \times 100$ grid of $(r, p)$ values for several values of the number of observed missense variants $n$, using 100 simulations per grid point (Supplementary Fig. S2.9). As expected, the clustering statistic is most powerful when the clustered component is both narrow and prevalent, that is, when $r \ll 1$ and $p \to 1$. Power also increases with the number of observed missense variants, reflecting the greater ability to resolve localized spatial concentration when more variants are observed.

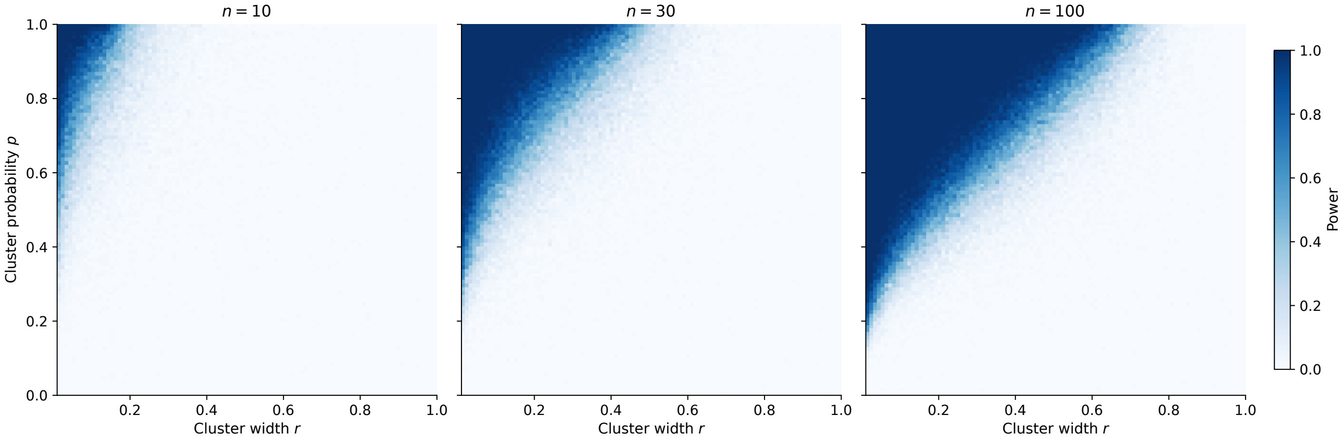


Supplementary Figure S2.9: **Power of the missense clustering test.** Power was estimated under a two-component mixture model in which observed missense variants were sampled from $\mathcal{U}(0, 1)$ with probability $1 - p$ and from a clustered component $\mathcal{U}((1 - r)/2, (1 + r)/2)$ with probability $p$. Panels correspond to different numbers of observed missense variants $n$. Power was evaluated on a $100 \times 100$ grid of $(r, p)$ values using 100 simulations per grid point.

### 4 $P$-value combination and false discovery control

For each gene, ASCEND computes five $P$ values:

- a LoF enrichment $P$ value from the exact Poisson test of *de novo* burden relative to mutational expectation (Eq. S2.10);
- a missense clustering $P$ value from the approximation to the distribution of restricted clustering statistic (Eq. S2.43);
- three Irwin-Hall-Poisson (IHP) $P$ values jointly taking into account missense enrichment and scores of individual variants, computed separately for AlphaMissense, PrimateAI-3D, and REVEL scores (Eq. S2.20).

The three IHP $P$ values are expected to be strongly dependent because the underlying scores are correlated and are evaluated on the same observed missense variants. We therefore combine them using the Cauchy combination method with equal weights [16].

We then combine three sources of gene-level evidence: LoF enrichment, missense clustering, and the combined IHP score-enrichment signal. Under the null, these components are expected to capture largely distinct aspects of the mutation process: LoF counts, missense spatial configuration, and missense score distribution conditional on mutational expectation. Because all of these factors are expected to be independent under the null, we use the product of P-values as our statistic. Although the standard approach for the assessment of significance is Fisher's method where significance is assessed with the $\chi^2$ distribution, the [discrete] Poisson P-value for pLoF enrichment violates the continuity assumption of Fisher. To address this, we use a discrete-case modification of Fisher's approach. Finally, the combined per-gene P-values are weighted by weights monotonically increasing with the estimates of selection against heterozygous loss-of-function variants ($s_{\text{het}}$) and weighted FDR taking into account CES and CHIP genes is applied.

#### 4.1 Discrete-case Fisher combination

Consider a set of independent P-values $\{p_1, \ldots, p_m\}$, where under the null hypothesis $p_i \sim \mathcal{U}(0, 1)$ for all $i = 1, \ldots, m$. Because $-2 \ln p_i \sim \chi^2_2$, the combined statistic

$$T = -2 \ln \left( \prod_{i=1}^{m} p_i \right) = -2 \sum_{i=1}^{m} \ln p_i \sim \chi^2_{2m} \tag{S2.46}$$

gives the standard Fisher combination test.

Now suppose that $p_1$ is obtained from a discrete test, whereas the remaining P-values are continuously and uniformly distributed under the null. In this case, $p_1$ is no longer uniformly distributed, and the $\chi^2_{2m}$ null distribution of $T$ no longer holds. However, the continuous component of the statistic,

$$X = -2 \sum_{i=2}^{m} \ln p_i \sim \chi^2_{2(m-1)}, \tag{S2.47}$$

retains its analytical null distribution.

Suppose that $p_1$ is obtained from a one-sided Poisson enrichment test with mutational expectation $\lambda$. For each possible observed count $j$, the corresponding P-value is

$$q_j = \mathbb{P}\{K \geq j \mid K \sim \text{Pois}(\lambda)\}. \tag{S2.48}$$

The null distribution of the combined statistic can then be obtained by marginalizing over all possible outcomes of the Poisson test. For an observed value $\hat{T}$, the combined P-value is

$$\begin{aligned}
P_{\text{Fisher,discrete}} &= \mathbb{P}\{T \geq \hat{T} \mid \lambda\} \\
&= \sum_{j=0}^{\infty} \mathbb{P}\{K = j \mid \lambda\} \mathbb{P}\{X \geq \hat{T} + 2 \ln q_j\} \\
&= \sum_{j=0}^{\infty} \frac{e^{-\lambda} \lambda^j}{j!} \left[ 1 - F_{\chi^2_{2(m-1)}} \left( \hat{T} + 2 \ln q_j \right) \right],
\end{aligned} \tag{S2.49}$$

where $F_{\chi^2_{2(m-1)}}$ denotes the cumulative distribution function of the chi-squared distribution with $2(m-1)$ degrees of freedom.

This formulation explicitly accounts for the discreteness of the Poisson test, avoiding the conservativeness introduced by applying the standard Fisher combination to discrete P-values when the remaining P-values are continuous. The approach can be generalized to multiple discrete component tests by marginalizing over their joint null distribution.

Using simulations, we assessed the calibration of three procedures for combining discrete pLoF enrichment P-values with approximately continuous IHP P-values across a range of pLoF and missense mutational expectations: standard Fisher combination, Fisher combination with components yielding $P = 1$ omitted and the degrees of freedom adjusted accordingly, and discrete-case Fisher combination as defined in Eq. S2.49. The simulations retained the probability mass at $P = 1$ in the IHP null distribution. As expected, all three procedures yielded similar results at large mutational expectations, where the continuous approximation is appropriate. At smaller expectations, however, standard Fisher combination yielded conservative P-values, whereas omitting unit P-values resulted in anticonservative P-values. Although ASCEND implements all three procedures, we recommend using the discrete-case Fisher combination (Supplementary Fig. S2.10).

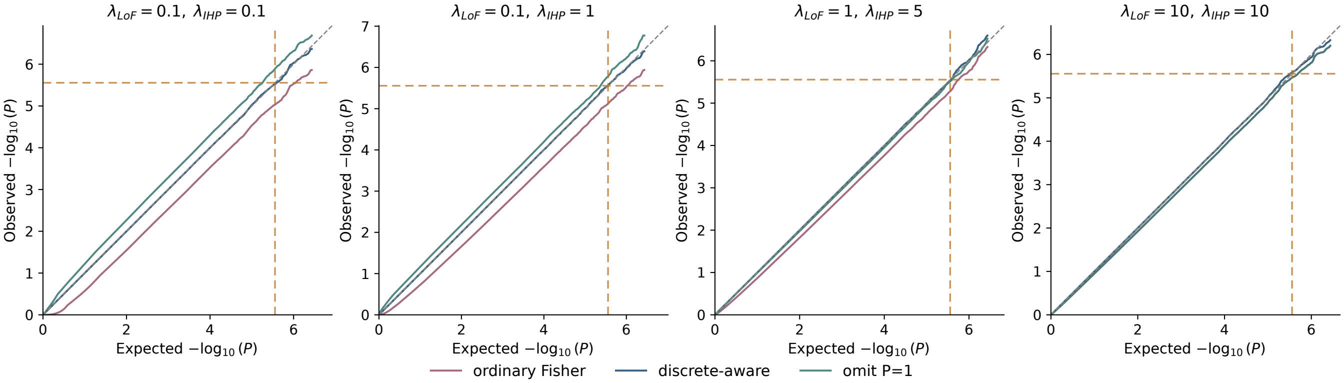


Supplementary Figure S2.10: **Calibration of Fisher combination with discrete component P-values.** Q–Q plots compare standard Fisher combination, Fisher combination with components yielding $P = 1$ omitted, and discrete-case Fisher combination across four pairs of pLoF and missense mutational expectations. Simulations were performed using independent null components, retaining the probability mass at $P = 1$ in the IHP null distribution.

#### 4.2 Weighted FDR procedure

The phenotypes analyzed here are expected to incur substantial fitness costs, and genes underlying dominant monogenic forms of these phenotypes are expected to be enriched for strong purifying selection against heterozygous loss-of-function variation. We therefore use gene-level estimates of selection against heterozygous LoF variation, $s_{\text{het}}$, as an additional source of information.

To incorporate this information while retaining control of the false discovery rate, we apply weighted multiple-testing correction following the weighted FDR (wFDR) framework of Genovese et al. [17]. Let $m$ denote the number of tested genes and let $\omega_g$ be a nonnegative weight assigned to gene $g$, normalized so that

$$\frac{1}{m} \sum_{g=1}^{m} \omega_g = 1. \tag{S2.50}$$

Weighted P-values are then defined as

$$Q_g = \frac{P_{g,\text{DN}}}{\omega_g}. \tag{S2.51}$$

Genes assigned zero weight are not rejected. Provided that the null P-values remain valid conditional on the weights, applying Bonferroni or Benjamini–Hochberg correction to $Q_g$ controls the family-wise error rate or the false discovery rate, respectively, under the corresponding assumptions of each procedure. In ASCEND, Bonferroni correction uses $m = 17{,}962$ tested genes, and FDR control is performed using the Benjamini–Hochberg procedure applied to the weighted P-values, with additional censoring described below.

**Estimation of weights.** To obtain the weights, we fitted a mixture of two Beta distributions to the normalized ranks of the lower bounds of the 95% confidence intervals for $s_{\text{het}}$ among genes associated with autosomal dominant disorders in OMIM. Let $A$ denote the event that a gene is associated with an autosomal dominant disorder in OMIM and let $r$ denote its normalized rank. By Bayes' theorem,

$$\mathbb{P}(A \mid r) = \frac{f(r \mid A)\mathbb{P}(A)}{f(r)} \propto f(r \mid A), \tag{S2.52}$$

where the proportionality follows from the uniform distribution of normalized ranks across all genes.

We approximate the conditional density $f(r \mid A)$ by a two-component Beta mixture,

$$\hat{f}(r \mid A) = \pi f_{\text{Beta}}(r; a_1, b_1) + (1 - \pi) f_{\text{Beta}}(r; a_2, b_2), \tag{S2.53}$$

with fitted parameters

$$
\begin{aligned}
a_1 &= 1.343035, & \qquad b_1 &= 0.663058, \\
a_2 &= 8.961444, & \qquad b_2 &= 0.726601, \\
\pi &= 0.295817.
\end{aligned}
$$

The final weights are obtained by normalizing the fitted density across the tested genes:

$$
\omega_g = \frac{\hat{f}(r_g \mid A)}{\frac{1}{m} \sum_{g'=1}^{m} \hat{f}(r_{g'} \mid A)}. \tag{S2.54}
$$

The resulting weighting function is shown in Supplementary Fig. S2.11.

Thus, the weights are proportional to the estimated probability of a gene being associated with an autosomal dominant disorder in OMIM, conditional on the rank of its lower-bound $s_{\text{het}}$ estimate. This weighting scheme is consistent with the interpretation of weighted FDR as a frequentist analogue of Bayesian inference with hypothesis-specific prior probabilities [17]. Here, the estimated probability of dominant disease association serves as a proxy for the prior probability of association with the phenotype under study, allowing us to incorporate information on selective constraint while retaining frequentist control of the false discovery rate.

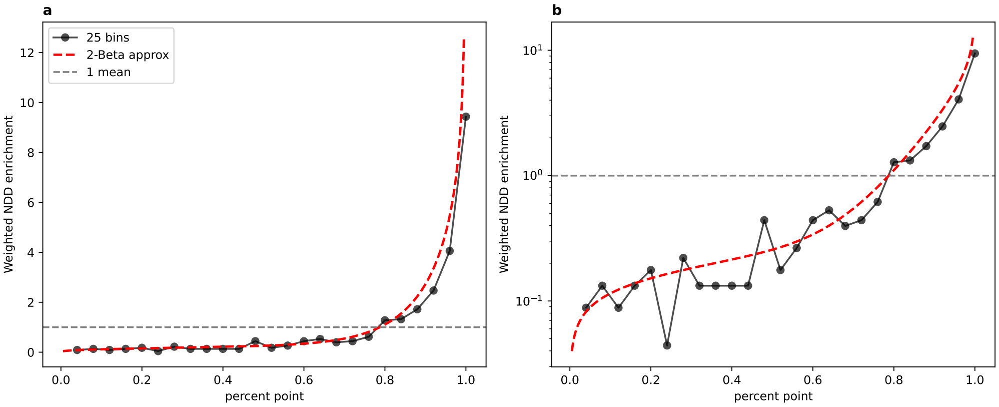


Supplementary Figure S2.11: **wFDR weights inferred from a two-component Beta mixture.** The red line shows the fitted weighting function. Black dots indicate the empirical proportions of genes associated with autosomal dominant disorders in OMIM across 25 bins of normalized ranks of the lower-bound $s_{\text{het}}$ estimates, scaled to have a mean of one.

#### 4.3 Censored Benjamini-Hochberg procedure.

A small number of genes can show apparent *de novo* enrichment because their mutation rates are misspecified by the baseline mutation model. In particular, drivers of clonal expansions in the male germline tissues, and drivers of clonal hematopoiesis can produce excess *de novo* variation mimicking the effects of disease ascertainment. Because these signals reflect mutation rate misspecification rather than ascertainment by phenotype, they should be considered as confounding.

To mitigate the effect of mutation rate misspecification in certain genes, we use a censored Benjamini-Hochberg procedure. Let $\mathcal{G}$ denote the full set of tested genes, with $m = |\mathcal{G}|$, and let $\mathcal{C} \subset \mathcal{G}$ denote a predefined set of genes flagged using external evidence. Define the censored testing set as

$$
\mathcal{G}_{\text{uncens}} = \mathcal{G} \setminus \mathcal{C}, \quad m_{\text{uncens}} = |\mathcal{G}_{\text{uncens}}|. \tag{S2.55}
$$

For genes in $\mathcal{G}_{\text{uncens}}$, let

$$
Q_{(1)} \leq Q_{(2)} \leq \cdots \leq Q_{(m_{\text{uncens}})}
$$

denote the ordered weighted $P$ values. At target FDR level $\alpha$, the censored BH procedure rejects all hypotheses with

$$Q_g \leq Q_{(k)}, \text{ where } k = \max\left\{ i : Q_{(i)} \leq \alpha \frac{i}{m_{\text{uncens}}} \right\}. \tag{S2.56}$$

Therefore, genes in $\mathcal{C}$ are not considered in the discovery procedure, regardless of their weighted $P$ values.

The censoring set $\mathcal{C}$ is defined using information external to the analyzed disease cohorts, including genes implicated in clonal expansions in the male germline reported in Refs. [4, 12, 18], nominal clonal expansion candidates from Neville et al. [18], and genes implicated in in clonal hematopoiesis [19]. Because this censoring rule is fixed independently of the disease-cohort $P$ values, it does not inflate the false-discovery rate among the uncensored hypotheses [20]. As with weighted FDR, externally defined censoring can only reduce power if the censoring rule is dependent on the signal. As it was demonstrated that germline clonal expansion drivers and clonal hematopoiesis drivers are enriched in genes causing congenital disorders, our conservative censoring should result in conservative FDR estimates.

This procedure controls FDR for discoveries among genes in $\mathcal{G}_{\text{uncens}}$ under the usual BH assumptions, provided that null $P$ values for uncensored genes are uniform or conservative after weighting and that the censoring rule is independent of $P$ values under null.

### 5 Deviations from ASCEND model assumptions

In this section, we examine the robustness of ASCEND statistics to violations of the assumptions underlying their null distributions.

#### 5.1 Discreteness of mutational targets

Both the IHP and clustering statistics rely on continuous approximations to inherently discrete distributions. In the IHP test, the transformed values $x_v^*$ (Eq. S2.13) are discrete due to the finite number of possible missense SNVs and potential ties in pathogenicity scores. Because $x_v^*$ is defined as a lower-tail probability excluding the focal variant itself, its null distribution is stochastically dominated by the continuous $\mathcal{U}(0, 1)$ distribution. The Irwin–Hall approximation therefore yields conservative P-values.

Similarly, in the clustering statistic, recurrent variants are assigned equally spaced virtual coordinates within their corresponding mutation-rate intervals (Eq. S2.44). This correction is expected to render the clustering statistic conservative when individual intervals constitute a substantial fraction of the gene's mutational target.

To assess the magnitude of these effects, we considered two models of discreteness: (i) a partition of the unit interval into equally sized bins and (ii) a single large discrete interval with the remaining mutational probability distributed continuously. The latter model captures the effects of highly mutable sites or, in the case of IHP, ties in pathogenicity scores. Under both models, discreteness generally resulted in conservative P-values, with the effect diminishing as the resolution of the mutational target increased (Supplementary Fig. S2.12). Given the large number of possible missense variants in most genes, we expect these effects to be modest in practice, consistent with the empirical calibration of ASCEND statistics in Extended Data Fig. 1.

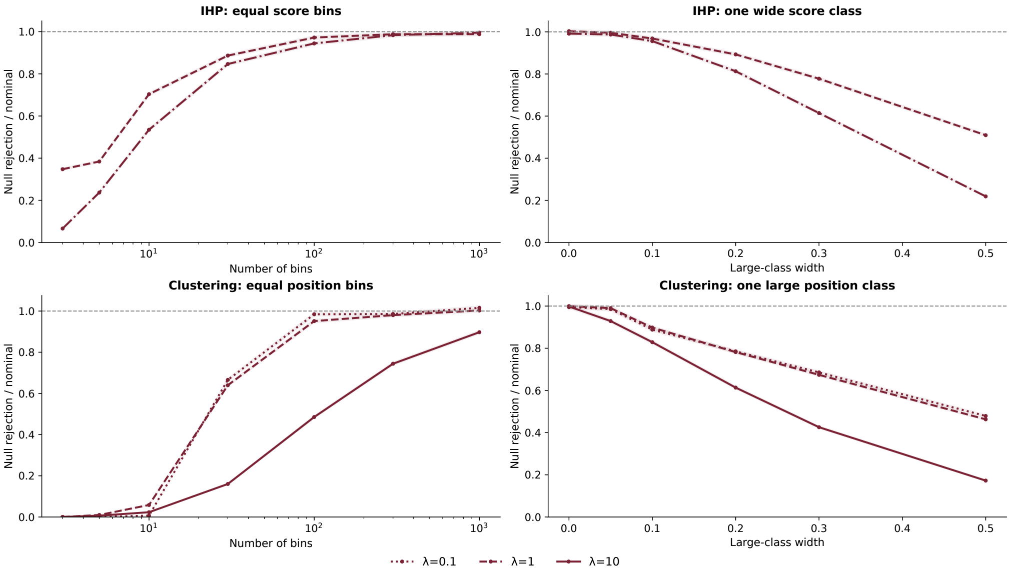


Supplementary Figure S2.12: **Effect of discreteness on the calibration of the IHP and clustering statistics.** Ratios of empirical to nominal null rejection rates under two models of discreteness: equally sized mutation-rate intervals (left) and a single large discrete interval with a continuous remainder (right). Different line types correspond to different mutational expectations ($\lambda$). Horizontal dashed lines indicate the nominal rejection rate.

#### 5.2 Mutation rate model misspecification

To examine the effects of inaccurate mutation rate estimates on the calibration of ASCEND statistics, we simulated mutation counts under a Gamma–Poisson model, in which true gene-level mutational expectations vary around their nominal values. Our results show that modest levels of unaccounted mutation rate heterogeneity result in only minor inflation of null rejection rates for both the Poisson and IHP tests. As expected, the effect of mutation rate misspecification increases with the gene-level mutational expectation (Supplementary Fig. S2.13).

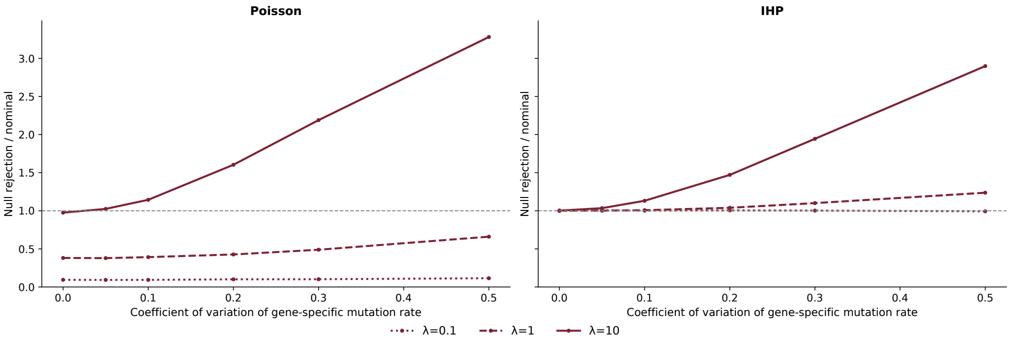


Supplementary Figure S2.13: **Effect of gene-level mutation rate misspecification on null calibration.** Ratios of empirical to nominal null rejection rates for the Poisson enrichment test (left) and the IHP test (right), as a function of the coefficient of variation of gene-level mutation rates. True mutational expectations are sampled from a Gamma distribution with mean $\lambda$ and the specified coefficient of variation, while the tests use the fixed nominal expectation $\lambda$. Different line types correspond to different values of $\lambda$ at a significance threshold of $\alpha = 0.05$. Shaded regions indicate exact 95% binomial confidence intervals.

#### 5.3 Batch effects and non-uniform quality of variant calling

The core model of ASCEND assumes that, for every variant $v$ occurring at a position with mutation rate $\mu_v$, the event of observation of the variant $\mathbf{1}_v$ in an individual under the null is given by

$$\mathbf{1}_v \sim \text{Bernoulli}(\mu_v),$$

and, because $\mu_v \ll 1$, it approximately holds that, in a cohort of $N$ individuals,

$$K_v = \sum_{i=1}^{N} \mathbf{1}_{v,i} \sim \text{Pois}(N\mu_v),$$

where $K_v$ tracks the number of occurrences of $v$. If, however, $\mathbf{1}_v$ is additionally influenced by other factors besides $\mu_v$, then $N\mu_v$ may not reflect the expectation of $K_v$ correctly. And, due to the additional variance brought about by these factors, Poisson distribution may not adequately capture the uncertainty.

##### 5.3.1 Variant-specific inclusion probabilities

Let's assume that, conditional on $v_i$ occurring, it is included in the callset with probability $\pi_i$, then

$$\mathbf{1}_{v_i} \sim \text{Bernoulli}(\mu_i \pi_i).$$

If we consider a gene $g$ and a cohort of size $N$, then

$$K_g = \sum_{j=1}^{N} \sum_{i \in g} \mathbf{1}_{v_i,j},$$

which gives

$$\begin{aligned}
\mathbb{E}[K_g] &= N \sum_{i \in g} \mu_i \pi_i \\
\text{Var}[K_g] &= N \sum_{i \in g} \mu_i \pi_i (1 - \mu_i \pi_i) = \mathbb{E}[K_g] - N \sum_{i \in g} (\mu_i \pi_i)^2 \approx \mathbb{E}[K_g],
\end{aligned}$$

thus justifying the Poisson assumption. The product $\mu_i \pi_i$ is generally not known and is obtained via scaling of the assumed mutation rates $\mu_v^*$ by the counts of observed synonymous variants $n_{\text{syn}}$. Let's assume that $n_{\text{syn}} \gg 1$ and therefore

$$n_{\text{syn}} \approx \mathbb{E}[n_{\text{syn}}] = N \sum_{v' \in \mathcal{V}_{\text{syn}}} \mu_{v'} \pi_{v'}.$$

Writing an expression for the expected number of variants in gene $g$ under the synonymous-scaled mutation model gives

$$\begin{aligned}
\hat{\lambda}_g &= N \sum_{i \in g} \mu_i^* \frac{n_{\text{syn}}}{\lambda_S} \\
&\approx N \sum_{i \in g} \mu_i^* \frac{N \sum_{v' \in \mathcal{V}_{\text{syn}}} \mu_{v'} \pi_{v'}}{N \sum_{v' \in \mathcal{V}_{\text{syn}}} \mu_{v'}^*} \\
&= N \sum_{i \in g} \mu_i^* \frac{\sum_{v' \in \mathcal{V}_{\text{syn}}} \mu_{v'} \pi_{v'}}{\sum_{v' \in \mathcal{V}_{\text{syn}}} \mu_{v'}^*}.
\end{aligned}$$

If the assumed mutation rates are proportional to the true mutation rates, $\mu_i^* = c\mu_i$, with the same proportionality constant $c$ across variant classes, this reduces to

$$\hat{\lambda}_g \approx N \sum_{i \in g} \mu_i \frac{\sum_{v' \in \mathcal{V}_{\text{syn}}} \mu_{v'} \pi_{v'}}{\sum_{v' \in \mathcal{V}_{\text{syn}}} \mu_{v'}}.$$

By contrast, the actual expectation of the observed number of variants in gene $g$ is

$$
\begin{aligned}
\mathbb{E}[K_g] &= N \sum_{i \in g} \mu_i \pi_i \\
&= N \sum_{i \in g} \mu_i \frac{\sum_{i \in g} \mu_i \pi_i}{\sum_{i \in g} \mu_i}.
\end{aligned}
$$

And thus, the synonymous-scaled mutation model gives the correct expectation whenever

$$
\frac{\sum_{i \in g} \mu_i \pi_i}{\sum_{i \in g} \mu_i} = \frac{\sum_{v' \in \mathcal{V}_{\text{syn}}} \mu_{v'} \pi_{v'}}{\sum_{v' \in \mathcal{V}_{\text{syn}}} \mu_{v'}}. \tag{S2.57}
$$

In other words, it is sufficient that the mutation-rate-weighted mean probability of inclusion is the same among variants contributing to the gene-level test and among synonymous variants used for normalization. In particular, the individual inclusion probabilities $\pi_i$ need not be identical across variants. If inclusion probability is independent of the mutation rate and has the same expectation in the two variant sets, condition S2.57 holds in expectation.

##### 5.3.2 Cohort-specific inclusion probabilities

An important special case arises when the probability of including a variant differs between cohorts rather than between variant classes. Let the dataset consist of cohorts $c = 1, \ldots, C$, with $N_c$ individuals in cohort $c$, and let $\pi_c$ denote the probability that an occurring variant is included in the callset in that cohort. Then, for variant $v_i$ in an individual from cohort $c$,

$$
\mathbf{1}_{v_i,c} \sim \text{Bernoulli}(\mu_i \pi_c).
$$

The total number of observed variants in gene $g$ therefore has expectation

$$
\begin{aligned}
\mathbb{E}[K_g] &= \sum_{c=1}^{C} N_c \sum_{i \in g} \mu_i \pi_c \\
&= \left( \sum_{c=1}^{C} N_c \pi_c \right) \sum_{i \in g} \mu_i.
\end{aligned}
$$

Similarly to the case above,

$$
\text{Var}[K_g] = \sum_{c=1}^{C} N_c \sum_{i \in g} \mu_i \pi_c (1 - \mu_i \pi_c) \approx \mathbb{E}[K_g],
$$

since $\mu_i \pi_c \ll 1$.

The expected number of observed synonymous variants is

$$
\mathbb{E}[n_{\text{syn}}] = \left( \sum_{c=1}^{C} N_c \pi_c \right) \sum_{v' \in \mathcal{V}_{\text{syn}}} \mu_{v'}.
$$

Consequently, scaling the mutation model by the observed synonymous burden introduces the same effective factor

$$
\bar{\pi} = \frac{\sum_{c=1}^{C} N_c \pi_c}{\sum_{c=1}^{C} N_c}
$$

into the expected counts of both synonymous and tested variants. Thus, assuming that cohort-specific inclusion probabilities affect synonymous and tested variants equally within each cohort, differences in variant-calling quality between cohorts are absorbed by synonymous normalization and do not bias the expected gene-level count.

##### 5.3.3 Region-specific inclusion probabilities

A more problematic case arises when inclusion probabilities vary systematically between genomic regions. Consider two regions, $\mathcal{R}_1$ and $\mathcal{R}_2$, with inclusion probabilities $\pi_1$ and $\pi_2$, respectively, and assume that every gene $g$ lies entirely within one of the two regions. For a variant $v_i$ located in region $\mathcal{R}_r$,

$$\mathbf{1}_{v_i} \sim \mathrm{Bernoulli}(\mu_i \pi_r).$$

Consequently, for a gene $g \subset \mathcal{R}_r$,

$$\begin{aligned}
\mathbb{E}[K_g] &= N\pi_r \sum_{i \in g} \mu_i, \\
\mathrm{Var}[K_g] &= N \sum_{i \in g} \mu_i \pi_r (1 - \mu_i \pi_r) \approx \mathbb{E}[K_g],
\end{aligned}$$

so the Poisson approximation itself remains valid.

Let

$$M_{S,r} = \sum_{v' \in \mathcal{V}_{\mathrm{syn}} \cap \mathcal{R}_r} \mu_{v'}$$

denote the total synonymous mutation rate in region $\mathcal{R}_r$. The expected genome-wide synonymous count is then

$$\mathbb{E}[n_{\mathrm{syn}}] = N \left( \pi_1 M_{S,1} + \pi_2 M_{S,2} \right).$$

Thus, genome-wide synonymous normalization estimates the effective inclusion probability

$$\bar{\pi}_S = \frac{\pi_1 M_{S,1} + \pi_2 M_{S,2}}{M_{S,1} + M_{S,2}}.$$

For a gene in region $\mathcal{R}_r$, the resulting expected count is therefore approximately

$$\hat{\lambda}_g = N\bar{\pi}_S \sum_{i \in g} \mu_i,$$

whereas its true expectation is

$$\mathbb{E}[K_g] = N\pi_r \sum_{i \in g} \mu_i.$$

Unless $\pi_r = \bar{\pi}_S$, condition S2.57 is violated and the genome-wide normalization produces a region-specific multiplicative bias.

This bias can, however, be removed by introducing a region-specific correction factor

$$c_r = \frac{\pi_r}{\bar{\pi}_S}.$$

The corrected expectation

$$\hat{\lambda}_g^{\mathrm{corr}} = c_r \hat{\lambda}_g$$

then satisfies

$$\hat{\lambda}_g^{\mathrm{corr}} \approx N\pi_r \sum_{i \in g} \mu_i = \mathbb{E}[K_g].$$

###### 5.3.4 Non-uniform inclusion probabilities and the missense clustering statistic

The missense clustering statistic is conditional on the number of observed missense variants and thus is unaffected by a gene-wide multiplicative change in variant inclusion probability. Specifically, if every missense variant in gene $g$ is included with the same probability $\pi_g$, then the probability that an observed missense variant occurs at position $j$ is

$$
\begin{aligned}
\mathbb{P}(j \mid \text{variant observed in } g) &= \frac{\mu_j \pi_g}{\sum_{\ell \in g} \mu_\ell \pi_g} \\
&= \frac{\mu_j}{\sum_{\ell \in g} \mu_\ell}.
\end{aligned}
$$

Thus, the factor $\pi_g$ cancels, and the mutation-rate-scaled coordinates defined in Eq. S2.22 remain uniformly distributed under the null.

In contrast, if the inclusion probability varies across positions within a gene, such that position $j$ is observed with probability $\pi_j$, the conditional probability becomes

$$
\mathbb{P}(j \mid \text{variant observed in } g) = \frac{\mu_j \pi_j}{\sum_{\ell \in g} \mu_\ell \pi_\ell}.
$$

Consequently, coordinates constructed using $\mu_j$ alone are no longer uniform under the null. Regions with systematically higher inclusion probabilities may contain an excess of observed variants and therefore mimic biological clustering.

##### 5.4 Duplicate samples

To assess the effects of sample duplication on ASCEND calibration, we evaluated the null rejection rates of its three component statistics under varying fractions of duplicated observations. For each simulation replicate, we generated the number of observed variants from a Poisson distribution with expectation $\lambda$. Conditional on this count, we simulated: (i) variant counts for the Poisson enrichment test, (ii) draws from the $\mathcal{U}(0, 1)$ distribution for the IHP test, and (iii) variant positions on the unit interval for the clustering test. We then introduced duplicate observations by resampling a random subset of simulated variants, with the expected number of duplicates determined by the specified duplication fraction and computed the test statistics.

Sample duplication had qualitatively different effects across the three ASCEND components (Supplementary Fig. S2.14). The Poisson test remained conservative at smaller mutational expectations and showed only modest inflation at $\lambda = 10$. The IHP test was generally well calibrated, with only mild inflation as the duplication fraction increased. In contrast, the clustering statistic was substantially more sensitive to duplication, with marked inflation even at low duplication fractions, particularly when the expected number of variants was small. These results indicate that sample duplication is unlikely to strongly affect the enrichment-based ASCEND components at realistic levels, but may have a larger impact on clustering-based inference.

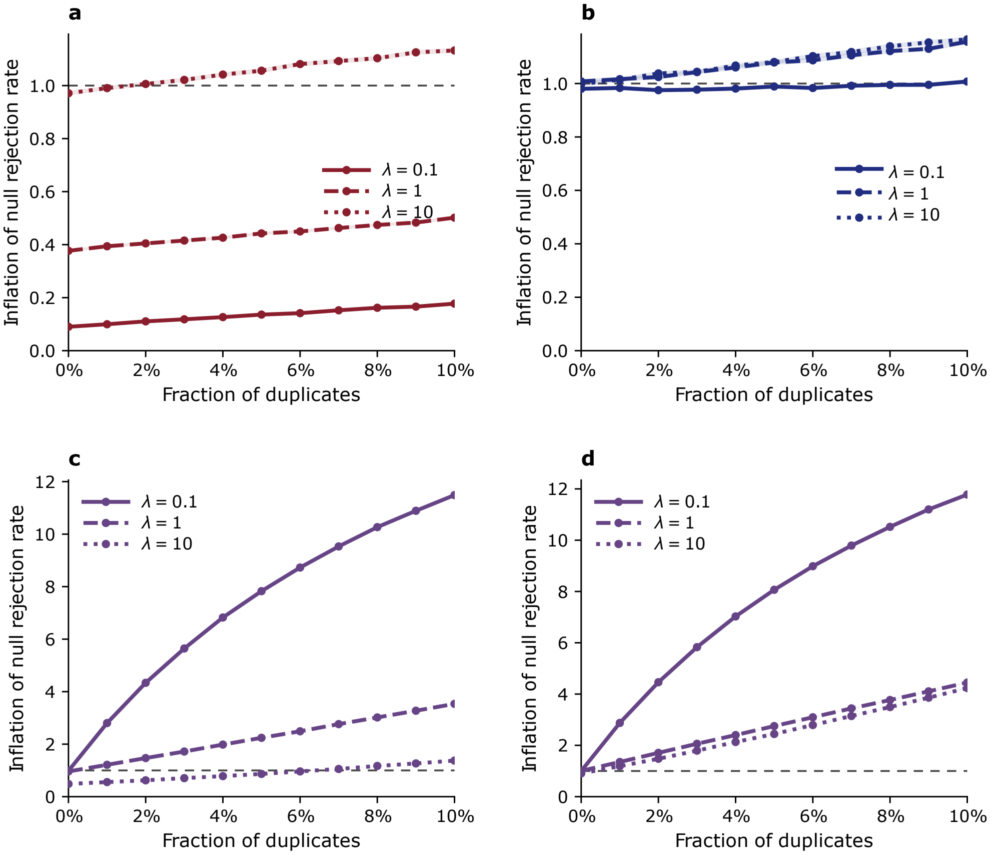


Supplementary Figure S2.14: **Effect of duplicated *de novo* variants on calibration of ASCEND statistics.** Inflation of empirical null rejection rates at significance level $\alpha = 0.05$ for (a) the Poisson test of pLoF counts, (b) the Irwin–Hall–Poisson (IHP) test, and the clustering test with (c) 100 and (d) 1000 discrete positions. In each setting, $10^6$ simulation replicates were generated for mutational expectations $\lambda = 0.1$, 1, and 10, and duplication fractions ranging from 0% to 10%. Lines show the ratio of empirical to nominal null rejection rates; shaded regions indicate exact 95% binomial confidence intervals. The horizontal dashed line indicates perfect calibration. Conservative behavior at low mutational expectations reflects the discreteness of the Poisson distribution, the probability of observing no missense variants in the IHP test, and the conservative recurrence correction used in the clustering statistic.

#### 5.5 Empirical assessment of null model assumptions

The validity of ASCEND statistics relies on the accuracy of the mutation rate model and the independence of observed mutational events. These assumptions may be violated due to inaccuracies in the mutation rate model itself, uneven sequencing coverage across the genome, or sample duplication within or across cohorts. To detect such violations, we developed three quality control tests based on the distribution of synonymous *de novo* variants. The first two tests operate on gene-level summary statistics, whereas the third requires variant-level recurrence information.

**Gene-level count distribution.** We assess the goodness of fit of the observed distribution of synonymous variant counts across genes using the $L_1$ distance between the observed and expected count histograms,

$$T_{L_1} = \sum_{k \geq 0} |O_k - E_k|, \tag{S2.58}$$

where $O_k$ and $E_k$ denote the observed and expected numbers of genes carrying $k$ synonymous variants, respectively. Conditional on the total number of observed synonymous variants, gene-level counts follow a multinomial distribution under the null, with probabilities proportional to gene-level synonymous mutation rates. The null distribution of $T_{L_1}$ is obtained by Monte Carlo sampling from this distribution.

**Excess of genes carrying multiple variants.** To detect overdispersion in gene-level synonymous variant counts, we test for an excess of genes carrying two or more synonymous variants. We use a one-sided binomial test with the null probability of success given by

$$p_{\geq 2} = \frac{1}{m} \sum_{g=1}^{m} \left[ 1 - e^{-\lambda_{g,\text{syn}}} (1 + \lambda_{g,\text{syn}}) \right], \tag{S2.59}$$

where $\lambda_{g,\text{syn}}$ is the synonymous mutational expectation for gene $g$ and $m$ is the number of analyzed genes.

**Excess of recurrent synonymous variants.** A more sensitive test for sample duplication can be constructed using recurrence counts of individual synonymous variants. To account for the previously established slight overdispersion of mutation counts under the Roulette mutation rate [21], we use a Gamma–Poisson null distribution with $\text{Var}(K_v) = 1.004\,\mathbb{E}(K_v)$. Under this model, the expected fraction of recurrent variants among all distinct observed synonymous variants is

$$p_{\text{rec}} = \frac{\sum_{v \in \mathcal{V}_{\text{syn}}} \mathbb{P}(K_v \geq 2)}{\sum_{v \in \mathcal{V}_{\text{syn}}} \mathbb{P}(K_v \geq 1)}, \tag{S2.60}$$

where $K_v$ denotes the number of observations of variant $v$. We then use a one-sided binomial test to assess whether the observed fraction of recurrent synonymous variants exceeds this expectation.

### 6 Calibration on simulated and population variants

To assess the calibration of ASCEND statistics under realistic distributions of gene-level mutational targets, we considered two complementary sampling schemes.

**Sampling from the mutation rate model.** We randomly sampled sets of $10^3$, $10^4$, and $10^5$ variants with probabilities proportional to their mutation rates under the Roulette model, generating 100 independent replicates for each sample size. For each replicate, we computed all eight ASCEND component statistics and assessed their null calibration using quantile–quantile (Q–Q) plots (Supplementary Fig. S1). This analysis evaluates the joint effects of discreteness, continuous distribution approximations, and numerical approximations under a correctly specified mutation rate model, as well as the impact of potential dependencies between individual statistics on their combination.

**Sampling from population variation.** To assess calibration under departures from the assumed mutation rate model, we repeated the analysis using random samples of $10^3$, $10^4$, and $10^5$ rare variants ($\text{AF} < 0.01\%$) from gnomAD v4. To minimize the contribution of somatic variation and technical artifacts, we excluded CES genes, genes flagged in the gnomAD constraint annotations, and genes exhibiting a significant excess of missense variants relative to gnomAD mutational expectations. As above, we computed all eight ASCEND component statistics and assessed their calibration using Q–Q plots. Unlike sampling directly from Roulette, this analysis incorporates deviations from the mutation rate model arising from biological and technical factors in empirical sequencing data.

Together, these analyses complement the targeted simulations described above by assessing the cumulative effects of multiple potential sources of null model misspecification across a broad range of mutation counts.

### 7 Cross-condition *de novo* enrichment

#### 7.1 Correlation of gene-level *de novo* signals

To quantify the amount of shared gene-level *de novo* enrichment between two conditions, we model each gene as belonging to one of four latent classes: associated with neither condition, associated only with condition $A$, associated only with condition $B$, or associated with both. For gene $g$, let $K_{g,A}$ and $K_{g,B}$ denote the observed *de novo* counts in cohorts ascertained for conditions $A$ and $B$, and let $\lambda_{g,A}$ and $\lambda_{g,B}$ denote the corresponding mutational expectations.

Let

$$Z_{g,A}, Z_{g,B} \in \{0,1\}^2$$

indicate whether gene $g$ is associated with conditions $A$ and $B$, respectively. We define the probabilities of each of the latent classes across the genome as

$$\pi_A = \mathbb{P}(Z_{g,A} = 1),\ \pi_B = \mathbb{P}(Z_{g,B} = 1),\ \pi_{A|B} = \mathbb{P}(Z_{g,A} = 1 \mid Z_{g,B} = 1),$$

and write

$$\pi_{AB} = \mathbb{P}(Z_{g,A} = 1, Z_{g,B} = 1) = \pi_{A|B}\pi_B.$$

For a single condition, we model the count distribution as a mixture of a null component and a disease-associated component. Under the null,

$$f_0(k \mid \lambda) = \text{Pois}(k \mid \lambda). \tag{S2.61}$$

For disease-associated genes, we use a negative-binomial component,

$$f_1(k \mid \lambda, r, \theta) = \text{NB}(k \mid \lambda, r, \theta), \tag{S2.62}$$

where $r$ controls overdispersion and $\theta$ controls the mean enrichment of *de novo* counts relative to mutational expectation. Under this parametrization,

$$\mathbb{E}(K \mid Z = 1) = \theta\lambda, \qquad \text{Var}(K \mid Z = 1) = \theta\lambda + \frac{(\theta\lambda)^2}{r}.$$

Conditional on the latent states, counts from the two cohorts are assumed to be independent:

$$\mathbb{P}(K_{g,A}, K_{g,B} \mid Z_{g,A}, Z_{g,B}) = \mathbb{P}(K_{g,A} \mid Z_{g,A})\mathbb{P}(K_{g,B} \mid Z_{g,B}). \tag{S2.63}$$

Thus, suppressing explicit conditioning on $\lambda_{g,A}$ and $\lambda_{g,B}$, the joint probability of the observed counts for gene $g$ is

$$\begin{aligned}
\mathbb{P}(K_{g,A}, K_{g,B}) &= \pi_{AB} f_1(K_{g,A} \mid \lambda_{g,A}, r, \theta) f_1(K_{g,B} \mid \lambda_{g,B}, r, \theta) \\
&+ (\pi_A - \pi_{AB}) f_1(K_{g,A} \mid \lambda_{g,A}, r, \theta) f_0(K_{g,B} \mid \lambda_{g,B}) \\
&+ (\pi_B - \pi_{AB}) f_0(K_{g,A} \mid \lambda_{g,A}) f_1(K_{g,B} \mid \lambda_{g,B}, r, \theta) \\
&+ (1 - \pi_A - \pi_B + \pi_{AB}) f_0(K_{g,A} \mid \lambda_{g,A}) f_0(K_{g,B} \mid \lambda_{g,B}).
\end{aligned} \tag{S2.64}$$

With some natural constraints on the values of $\pi_*$

$$0 \leq \pi_A \leq 1,\ 0 \leq \pi_B \leq 1,\ \max(0, \pi_A + \pi_B - 1) \leq \pi_{AB} \leq \min(\pi_A, \pi_B).$$

The parameter $\pi_{A|B} = \pi_{AB}/\pi_B$ quantifies directional sharing: the fraction of genes associated with condition $B$ that are also associated with condition $A$. Note that it also has a power interpretation: if the power to detect signal is equal to 1, it quantifies the genome-wide power of testing for association with condition $A$ restricted to the genes with signal in $B$ (see below).

**Parameter estimation.** We first estimate the Negative Binomial parameters $r$ and $\theta$ using the NDD cohort, which provides the best-powered estimate of the disease-associated *de novo* count distribution. Specifically, for LoF variants aggregated within genes, we maximize the single-condition mixture likelihood

$$\mathcal{L}(r, \theta, \pi_{\text{NDD}}) = \prod_{g \in \mathcal{G}} \left[ \pi_{\text{NDD}} f_1(K_{g,\text{NDD}} \mid \lambda_{g,\text{NDD}}, r, \theta) + (1 - \pi_{\text{NDD}}) f_0(K_{g,\text{NDD}} \mid \lambda_{g,\text{NDD}}) \right]. \tag{S2.65}$$

The resulting estimates $\hat{r}$ and $\hat{\theta}$ are then fixed when analyzing the remaining cohorts.

For each non-NDD condition $A$, we estimate its marginal associated-gene fraction $\pi_A$ by maximizing

$$\mathcal{L}(\pi_A \mid \hat{r}, \hat{\theta}) = \prod_{g \in \mathcal{G}} \left[ \pi_A f_1(K_{g,A} \mid \lambda_{g,A}, \hat{r}, \hat{\theta}) + (1 - \pi_A) f_0(K_{g,A} \mid \lambda_{g,A}) \right]. \tag{S2.66}$$

Finally, for each pair consisting of a secondary condition ($A$) and NDD, we estimate $\pi_{A|\mathrm{NDD}}$ using the joint likelihood in Eq. S2.64, with $\pi_A$, $\pi_{\mathrm{NDD}}$, $\hat{r}$, and $\hat{\theta}$ fixed. We use a uniform prior on $\pi_{A|\mathrm{NDD}}$ and report posterior means and credible intervals. These estimates quantify the degree of [directional] driver sharing at the gene level between each condition and NDD.

For each pair of cohorts, the procedure was run twice: once on the full set of processed genes and once after excluding genes censored for evidence of germline clonal expansion or clonal hematopoiesis (Fig. 3a in the Main Text).

#### 7.2 Independent filtering for cross-condition discovery

The mixture model above estimates the extent of shared *de novo* enrichment between pairs of conditions. To identify specific genes contributing to this sharing, we used an independent filtering procedure. For each secondary cohort (autism spectrum disorders, congenital heart diseases/congenital diaphragmatic hernia, and encephalopathic epilepsies), we restricted testing to genes that were Bonferroni significant in the NDD cohort and were not censored for evidence of germline clonal expansion or clonal hematopoiesis. We selected just the Bonferroni significant genes for the proper FDR control downstream. We then applied the Benjamini-Hochberg procedure to the unweighted $P$ values from the secondary cohort within this restricted gene set.

This procedure tests for secondary-cohort enrichment among genes already showing genome-wide significant evidence of association in NDD. Because the filtering criterion is based on NDD data and is therefore external information, it is independent of the secondary cohort null $P$ values under the assumption that the signals are disjoint. Thus, analogous to weighted FDR and independent filtering, this restriction changes the tested family and reduces the multiple-testing burden, but does not inflate FDR for discoveries in the secondary cohort.

For further justification of the approach, see Ref. [20].

### 8 Implementation, runtimes and system requirements

ASCEND was implemented in Python and designed to run on standard research computing infrastructure. The pipeline consists of two main stages: cohort-level preprocessing and gene-level association testing. The preprocessing stage converts annotated *de novo* variants into shareable cohort-level summary statistics and augments these summaries with packaged mutation rate reference annotations. The association-testing stage uses these summary statistics to compute component $P$ values, combine evidence across variant classes, and perform weighted false-discovery rate control. Source code and documentation are available at `https://github.com/hms-dbmi/ASCEND`.

**Software requirements.** Analyses were run using Python 3.10.18 with NumPy 2.2.6, SciPy 1.14.0, and pandas 2.3.2. ASCEND runs as a single-process CPU workflow and does not require a GPU or other specialized hardware.

**Input files.** ASCEND can be run either from a VCF-like file containing observed *de novo* variants or from precomputed per-gene summary statistics. For VCF-like input, each non-header row is treated as one observed *de novo* variant and must contain chromosome, position, reference allele, and alternate allele fields. Variants are matched to the packaged ASCEND annotation table using the chromosome-position-reference-alternate key, and recurrent observations of the same variant are counted as separate observations. Alternatively, users may provide a per-gene summary-statistics file containing observed loss-of-function and synonymous variant counts, missense score sums, and observed missense variant positions. ASCEND then adds the packaged reference annotations required for association testing. The output consists of a [shareable] joint summary-statistics file for the input cohorts and a file annotated with per-gene results of the statistical analysis.

**Hardware.** Runtime benchmarks were performed on the Harvard Medical School O2 cluster using a single CPU core on an Intel Xeon Platinum 8468 node running Red Hat Enterprise Linux 9.8. The benchmark job was allocated one CPU core and 10 GB of memory.

**Runtime.** For runtime benchmarking, *de novo* variants from the control cohort were bootstrapped to datasets containing 1,000, 10,000, 100,000, or 1,000,000 variants, with three replicates per dataset size. Preprocessing and reference annotation were dominated by the approximately fixed cost of reading and matching the packaged annotation files, and therefore varied only modestly with the number of observed variants, requiring approximately two minutes per run. In contrast, gene-level association testing scaled with the number of analyzed variants, requiring approximately 2 seconds for 1,000 variants and approximately 64 seconds for 1,000,000 variants. After cohort-level summaries were generated, $P$-value combination and false-discovery correction were negligible in runtime ($< 1$ second). Runtime benchmarking results are shown in Supplementary Fig. S2.15.

**Memory and storage.** Peak memory usage was recorded for the largest benchmark dataset, containing 1,000,000 bootstrapped *de novo* variants. Peak memory usage was approximately 201 MB during preprocessing and reference annotation and approximately 58 MB during association testing. The summary-statistics files required for downstream meta-analysis were small relative to the input variant and reference annotation files, requiring approximately 5 MB per cohort. Thus, after cohort-level summaries are generated, ASCEND can be run on a standard laptop or workstation.

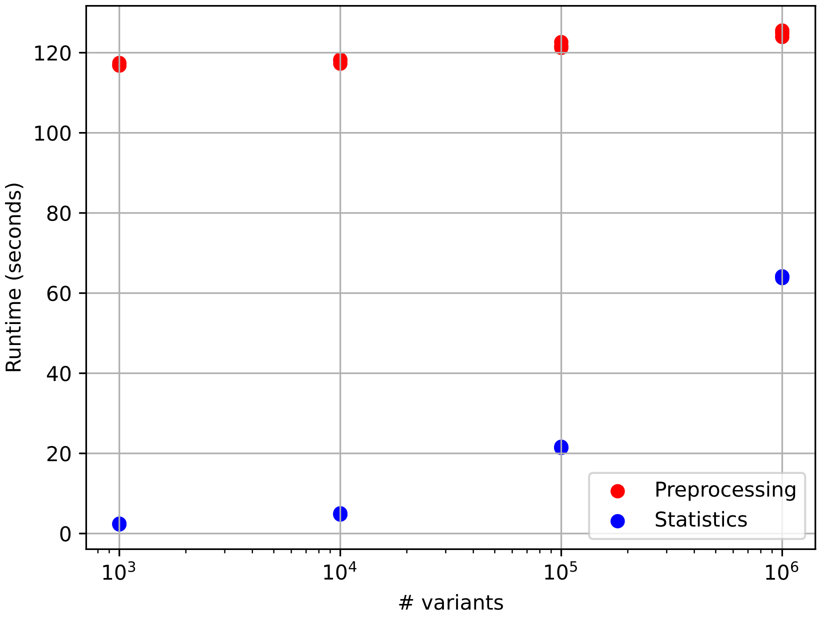


Supplementary Figure S2.15: **ASCEND runtime benchmark.** Runtime of preprocessing and reference annotation, and of gene-level association testing, across bootstrapped control *de novo* variant dataset containing $10^3$ to $10^6$ variants. Preprocessing runtime was dominated by the fixed cost of reading and matching packaged annotation files and remained approximately constant across dataset sizes. Association-testing runtime increased with the number of observed variants but remained under 70 seconds for $10^6$ variants.
