## Supplementary material for "Trio meta-analysis finds disease genes and quantifies diagnostic evidence": Suppl Text S3

### Supplementary Text S3: Diagnostic statistics for *de novo* variation (ASCEND-Diag framework)


Mikhail A. Moldovan[1,2] and Shamil R. Sunyaev[1,2]

[1]Department of Biomedical Informatics, Harvard Medical School, Boston, MA, USA
[2]Broad Institute of MIT and Harvard, Cambridge, MA, USA


#### Contents



| | | |
|---|---|---|
| **1** | **Model of ascertainment** | **2** |
| **2** | **Estimating diagnostic causal probability from *de novo* enrichment** | **3** |
| 2.1 | Count model | 3 |
| 2.2 | Estimates of $\kappa$ and $T$ | 4 |
| **3** | **Loss-of-function variants** | **7** |
| 3.1 | Application to an incoming diagnostic variant | 7 |
| 3.2 | Loss-of-function variants within a gene | 7 |
| 3.3 | Correction for loss-of-function misannotation | 7 |
| **4** | **Missense variants** | **9** |
| 4.1 | Gene-level missense enrichment | 9 |
| 4.2 | Genome-wide score-based mixture model | 9 |
| 4.3 | Gene-specific score-based mixture model | 11 |
| 4.4 | Combining missense enrichment and score information | 12 |
| **5** | **Benchmarking on the clinitian-reviewed diagnoses** | **12** |
| **6** | **Sensitivity to misspecification of parameters** | **13** |
| 6.1 | Misspecification of $p_{\text{null}}$ | 13 |
| 6.2 | Misspecification of $p_D$ | 14 |
| 6.3 | Winner's curse effect | 15 |
| **7** | **Sensitivity to assumptions about genetic architecture** | **16** |
| 7.1 | Homogeneous phenotype | 16 |
| 7.2 | Two homogeneous conditions | 17 |
| 7.3 | Multiple homogeneous conditions with one focal variant | 18 |
| 7.4 | Oligogenic component of $\mathcal{D}$ | 18 |

In aggregate, *De novo* variants contribute substantially to rare disease, but any particular *de novo* event is typically extremely rare. As a result, many observed *de novo* variants remain variants of uncertain significance at the point of clinical interpretation, even when they occur in genes with evidence of disease association [1, 2].

Here, we develop a statistical framework for estimating the probability that an observed *de novo* variant is responsible for the phenotype of an individual proband. The framework integrates information from cohort-level *de novo* enrichment, estimates of baseline mutation rates, variant functional class, and missense pathogenicity scores. Its goal is not to test whether a gene is enriched for *de novo* variation (this problem is addressed in Suppl. Text S2), but rather to quantify the diagnostic value of observing a specific variant in a patient with a broad (non-specific) clinical presentation.

Let $\mathcal{D}$ denote an umbrella phenotype, such as neurodevelopmental disorders (NDD), and let $\mathcal{A} = \{A_i\} \subset \mathcal{D}$ denote a collection of more specific conditions with clinical presentations falling within $\mathcal{D}$. For an observed variant $v$, let $A_v \in \mathcal{A}$ denote the specific condition associated with that variant. The penetrance of $v$ with respect to its associated condition is

$$\mathbb{P}(A_v \mid v),$$

the probability that a carrier of $v$ develops condition $A_v$. We define the *diagnostic causal probability* (DCP) as

$$T_{\mathcal{D},v} := \mathbb{P}(A_v \mid v, \mathcal{D}). \tag{S3.1}$$

Thus, $T_{\mathcal{D},v}$ is the probability that, among individuals with the umbrella phenotype $\mathcal{D}$ who carry $v$, the observed phenotype is specifically attributable to the variant-associated condition $A_v$. In this sense, DCP quantifies the diagnostic information gained by observing $v$ in a proband already known to have phenotype $\mathcal{D}$.

Throughout this supplement, we use the term “causal” in the sense of probabilistic causality: a variant is causal for $A_v$ if carrying the variant increases the probability of $A_v$ relative to baseline [3]:

$$v \to \{\mathbb{P}(A_v \mid v) > \mathbb{P}(A_v) > \mathbb{P}(A_v \mid v^c)\}.$$

Below, we aim to quantify this relationship under the assumed ascertainment by $\mathcal{D}$ and a model of genetic architecture.

This supplement derives estimators of $T_{\mathcal{D},v}$ and characterizes the assumptions under which they can be interpreted as diagnostic probabilities. We first define the ascertainment model and derive the relationship between penetrance, *de novo* enrichment, the effect of ascertainment, and DCP. We then show how DCP can be estimated from observed variant counts and mutational expectation, using an estimate that remains stable even if the counts are low. Next, we extend this framework separately to loss-of-function (LoF) and missense variants: LoF variants are modeled through gene-level enrichment, with an optional correction for LoF misannotation, whereas missense variants additionally incorporate pathogenicity score information through genome-wide and gene-specific mixture models. We then benchmark the resulting diagnostic statistics using clinician-reviewed diagnoses from UDN and PCGC. Finally, we examine sensitivity to violations of the core genetic-architecture assumptions, including homogeneous or partially homogeneous ascertainment phenotypes, oligogenic contributions, and selection-induced bias in variant counts stemming from conditioning on statistical significance.

### 1 Model of ascertainment

We assume that both the studied cohorts and incoming probands are ascertained under the same rule. In other words, conditional on being included as a case of $\mathcal{D}$, the probabilities of observing specific conditions in the reference cohort match their population prevalences within the umbrella phenotype. Thus, in a cohort of $N$ individuals ascertained for $\mathcal{D}$, the expected number of individuals with a specific condition $\mathcal{A} \subset \mathcal{D}$ is

$$\mathbb{E}\,(N_{\mathcal{A}} \mid \mathcal{D}) = N\mathbb{P}(\mathcal{A} \mid \mathcal{D}) = N\frac{\mathbb{P}(\mathcal{A})}{\mathbb{P}(\mathcal{D})}, \tag{S3.2}$$

where the last equality uses $\mathcal{A} \subset \mathcal{D}$.

We further make several assumptions about the genetic architecture of $\mathcal{D}$. First, each variant $v$ is associated with at most one specific condition, denoted $\mathcal{A}_v \subset \mathcal{D}$, although each specific condition may be associated with many distinct variants. Second, each specific condition is rare relative to the umbrella phenotype, so that $\mathbb{P}(\mathcal{A}) \ll \mathbb{P}(\mathcal{D})$

for all specific conditions $\mathcal{A} \subset \mathcal{D}$. Third, variants associated with different specific conditions do not modify one another's disease risks.

Finally, we ignore second-order events in which multiple independently causal *de novo* variants contributing to the same specific condition occur in the same individual. The effects of relaxing these assumptions on our inferences are addressed below.

For a *de novo* variant $v$, we assume that the baseline probability of its occurrence is well approximated by its mutation rate,

$$\mathbb{P}(v) \approx \mu_v \ll 1.$$

Let

$$p_{\mathcal{D}} := \mathbb{P}(\mathcal{D})$$

denote the prevalence of the umbrella phenotype, and let

$$\phi_v := \mathbb{P}(\mathcal{A}_v \mid v)$$

denote the penetrance of $v$ for its associated specific condition. Under the assumptions above, the probability that a carrier of $v$ satisfies the umbrella phenotype $\mathcal{D}$ can be decomposed as

$$\begin{aligned} \mathbb{P}(\mathcal{D} \mid v) &= \mathbb{P}(\mathcal{A}_v \mid v) + \mathbb{P}(\mathcal{D} \setminus \mathcal{A}_v \mid \mathcal{A}_v^c, v)\mathbb{P}(\mathcal{A}_v^c \mid v) \\ &\approx \phi_v + p_{\mathcal{D}}(1 - \phi_v), \end{aligned} \tag{S3.3}$$

where $\mathcal{A}_v^c$ denotes the complement of $\mathcal{A}_v$. The approximation of $p_{\mathcal{D}} \gg \mathbb{P}(\mathcal{A})$ states that, conditional on not having the variant-associated condition $\mathcal{A}_v$, the probability of satisfying $\mathcal{D}$ through another condition is close to the baseline prevalence of the umbrella phenotype.

By Bayes' theorem, the probability of observing $v$ in a cohort ascertained for $\mathcal{D}$ is

$$\begin{aligned} \mathbb{P}(v \mid \mathcal{D}) &= \mathbb{P}(v)\frac{\mathbb{P}(\mathcal{D} \mid v)}{p_{\mathcal{D}}} \\ &\approx \mathbb{P}(v)\left\{\frac{\phi_v}{p_{\mathcal{D}}} + (1 - \phi_v)\right\}. \end{aligned} \tag{S3.4}$$

Defining the ascertainment effect

$$\kappa_{\mathcal{D},v} := \frac{\phi_v}{p_{\mathcal{D}}}, \tag{S3.5}$$

and suppressing subscripts when unambiguous, Eq. S3.4 becomes

$$\mathbb{P}(v \mid \mathcal{D}) \approx \mathbb{P}(v)\left\{\kappa + (1 - \kappa p_{\mathcal{D}})\right\} = \mathbb{P}(v)\left\{1 + \kappa(1 - p_{\mathcal{D}})\right\}. \tag{S3.6}$$

Thus, $\kappa$ measures the enrichment of $v$ induced by ascertainment for $\mathcal{D}$, before accounting for the fact that some carriers of $v$ may satisfy $\mathcal{D}$ for reasons unrelated to $\mathcal{A}_v$.

The diagnostic causal probability (DCP) defined in Eq. S3.1 is then

$$\begin{aligned} T_{\mathcal{D},v} &= \mathbb{P}(\mathcal{A}_v \mid v, \mathcal{D}) = \frac{\mathbb{P}(\mathcal{A}_v \mid v)}{\mathbb{P}(\mathcal{D} \mid v)} \\ &\approx \frac{\phi_v}{\phi_v + p_{\mathcal{D}}(1 - \phi_v)} = \frac{\kappa}{1 + \kappa(1 - p_{\mathcal{D}})}. \end{aligned} \tag{S3.7}$$

This quantity is the fraction of observed carriers of $v$ in a cohort ascertained for $\mathcal{D}$ whose phenotype is attributable to the variant-associated condition $\mathcal{A}_v$. Both $T$ and $\kappa$ are defined with respect to the umbrella phenotype and the variant, but we omit these subscripts below when the context is clear.

### 2 Estimating diagnostic causal probability from *de novo* enrichment

#### 2.1 Count model

Consider a cohort of size $N$ ascertained for the umbrella phenotype $\mathcal{D}$, and suppose that $n$ copies of variant $v$ are observed. Let

$$\mu := N\mathbb{P}(v)$$

denote the expected number of occurrences of $v$ in the cohort under the assumed mutation rate model. For a *de novo* variant, $\mathbb{P}(v) \approx \mu_v$ is small, so the number of observed copies is well approximated by a Poisson random variable.

Under our model of ascertainment, observed copies of $v$ in a $\mathcal{D}$-ascertained cohort arise from two sources. Some carriers have the variant-associated condition $\mathcal{A}_v$; these copies are enriched by ascertainment and contribute diagnostic signal. Other carriers satisfy $\mathcal{D}$ for reasons unrelated to $v$; these copies represent background occurrence of the variant among cases. Let $n_{\mathcal{A}_v}$ and $n_B$ denote these latent counts, respectively, so that

$$n = n_{\mathcal{A}_v} + n_B.$$

Using Eq. S3.6, the total count and the two latent components may be written as

$$n \sim \text{Pois}\left(\mu\{1 + \kappa(1 - p_{\mathcal{D}})\}\right), \tag{S3.8a}$$

$$n_{\mathcal{A}_v} \sim \text{Pois}(\mu\kappa), \tag{S3.8b}$$

$$n_B \sim \text{Pois}\left(\mu(1 - \kappa p_{\mathcal{D}})\right). \tag{S3.8c}$$

Here $\kappa = \kappa_{\mathcal{D},v}$ is the effect of ascertainment.

Using the relationship between $\kappa$ and DCP from Eq. S3.7,

$$T = \frac{\kappa}{1 + \kappa(1 - p_{\mathcal{D}})},$$

we can equivalently parameterize the count model directly in terms of $T$. Solving for $\kappa$ gives

$$\kappa = \frac{T}{1 - T(1 - p_{\mathcal{D}})}.$$

Substituting this expression into Eq. S3.8 gives

$$n \sim \text{Pois}\left(\frac{\mu}{1 - T(1 - p_{\mathcal{D}})}\right), \tag{S3.9a}$$

$$n_{\mathcal{A}_v} \sim \text{Pois}\left(\frac{\mu T}{1 - T(1 - p_{\mathcal{D}})}\right), \tag{S3.9b}$$

$$n_B \sim \text{Pois}\left(\frac{\mu(1 - T)}{1 - T(1 - p_{\mathcal{D}})}\right). \tag{S3.9c}$$

If $T$ were known, then conditional on the total count $n$, the number of diagnostically attributable copies would satisfy

$$n_{\mathcal{A}_v} \mid n, T \sim \text{Binom}(n, T).$$

This agrees with the definition of DCP as the fraction of observed carriers of $v$ whose phenotype is attributable to $\mathcal{A}_v$. In the next subsection, we infer $T$ from the observed count $n$ and the mutational expectation $\mu$.

#### 2.2 Estimates of $\kappa$ and $T$

To estimate $T$ from the observed count $n$, define the Poisson mean

$$Y := \mu\{1 + \kappa(1 - p_{\mathcal{D}})\} = \frac{\mu}{1 - T(1 - p_{\mathcal{D}})}. \tag{S3.10}$$

The likelihood for $Y$ is

$$\mathcal{L}(Y \mid n) = e^{-Y} \frac{Y^n}{n!}. \tag{S3.11}$$

Because $\kappa \in [0, 1/p_{\mathcal{D}}]$, equivalently $T \in [0, 1]$, the realm of definition of $Y$ is

$$Y \in \left[\mu, \frac{\mu}{p_{\mathcal{D}}}\right].$$

Before imposing this restriction, the normalized likelihood in Eq. S3.11 has the form of a Gamma density with shape $n+1$ and scale 1. For uncertainty quantification, we restrict and normalize this likelihood over the realm of definition of $Y$. Equivalently, this corresponds to using a posterior obtained using this likelihood and a Uniform prior on $Y$ restricted to $[\mu, \mu/p_{\mathcal{D}}]$.

The direct likelihood estimate of $Y$ is

$$\widehat{Y}_{\mathrm{MLE}} = \begin{cases} \mu, & n < \mu, \\ n, & \mu \leq n \leq \mu/p_{\mathcal{D}}, \\ \mu/p_{\mathcal{D}}, & n > \mu/p_{\mathcal{D}}. \end{cases} \tag{S3.12}$$

Since the transformation from $Y$ to $\kappa$ is affine,

$$\widehat{\kappa}_{\mathrm{MLE}} = \frac{\widehat{Y}_{\mathrm{MLE}}/\mu - 1}{1 - p_{\mathcal{D}}}. \tag{S3.13}$$

For the estimates of DCP, it is convenient to define

$$T_1 := 1 - T(1 - p_{\mathcal{D}}) = \frac{\mu}{Y}, \qquad \frac{dY}{dT_1} = -\frac{\mu}{T_1^2}. \tag{S3.14}$$

Because $T \in [0, 1]$, the realm of definition of $T_1$ is

$$T_1 \in [p_{\mathcal{D}}, 1].$$

Transforming the normalized likelihood for $Y$ to $T_1$ gives a truncated inverse-gamma density,

$$f(T_1 \mid n, \mu, p_{\mathcal{D}}) = \frac{1}{F_{n+1}(1) - F_{n+1}(p_{\mathcal{D}})} \frac{\mu^{n+1}}{\Gamma(n+1)} T_1^{-(n+1)-1} \exp(-\mu/T_1), \qquad p_{\mathcal{D}} \leq T_1 \leq 1, \tag{S3.15}$$

and zero otherwise. Here $F_a(\cdot)$ denotes the CDF of an inverse-gamma distribution with shape $a$ and scale $\mu$. The corresponding density for $T$ is obtained by the linear transformation

$$T = \frac{1 - T_1}{1 - p_{\mathcal{D}}}. \tag{S3.16}$$

The mode of the untruncated inverse-gamma density for $T_1$ is $\mu/(n+2)$. After restriction to the realm of definition,

$$\widehat{T}_{1,\mathrm{mode}} = \min\left\{\max\left(\frac{\mu}{n+2}, p_{\mathcal{D}}\right), 1\right\}, \tag{S3.17}$$

with corresponding DCP mode

$$\widehat{T}_{\mathrm{mode}} = \frac{1 - \widehat{T}_{1,\mathrm{mode}}}{1 - p_{\mathcal{D}}}. \tag{S3.18}$$

For $n > 0$, the mean posterior estimate is

$$\widehat{T}_{1,\mathrm{MPE}} := \mathbb{E}(T_1 \mid n, \mu, p_{\mathcal{D}}) = \frac{F_n(1) - F_n(p_{\mathcal{D}})}{F_{n+1}(1) - F_{n+1}(p_{\mathcal{D}})} \frac{\mu}{n}, \tag{S3.19}$$

and therefore

$$\widehat{T}_{\mathrm{MPE}} := \mathbb{E}(T \mid n, \mu, p_{\mathcal{D}}) = \frac{1 - \widehat{T}_{1,\mathrm{MPE}}}{1 - p_{\mathcal{D}}}, \; n > 0. \tag{S3.20}$$

We use $\widehat{T}_{\mathrm{MPE}}$ because it remains stable in the low-count regime and reflects uncertainty near the boundaries of the parameter space. This is particularly important for short genes where discreteness of the observed count can make the MLE collapse to either $T = 0$ or $T = 1$.

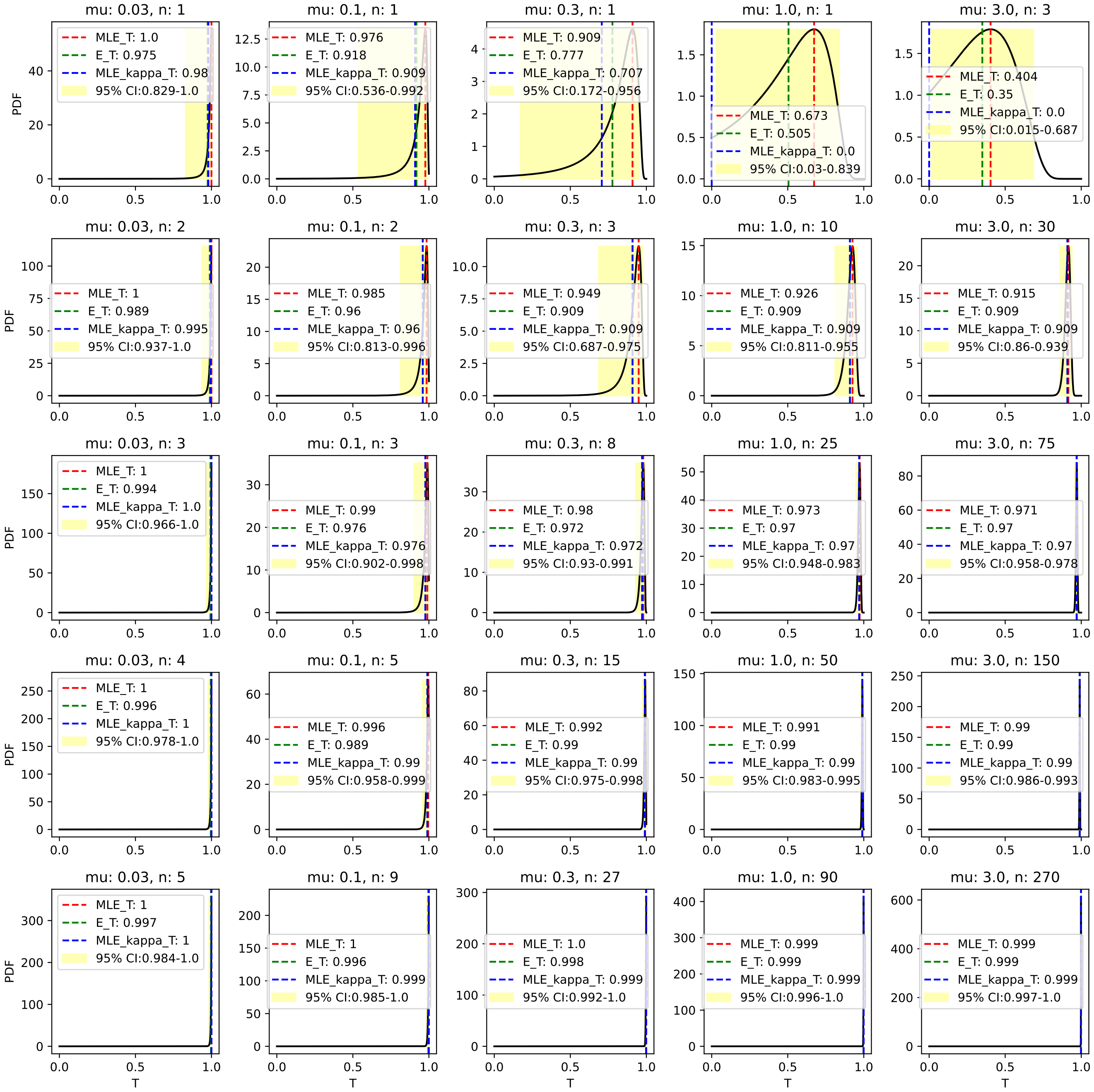


Supplementary Figure S3.1: **Posterior distributions and point estimates of diagnostic causal probability.** Posterior densities of $T$ are shown across representative combinations of mutational expectation $\mu$ and observed count $n$. Vertical lines indicate the direct likelihood estimate, the mean posterior estimate, and the estimate obtained by transforming the MLE of enrichment parameter $\kappa$. Shaded intervals indicate posterior credible intervals. The mean posterior estimate remains stable in low-count settings and near the boundary $T = 1$, where likelihood-based point estimates can become unstable.

### 3 Loss-of-function variants

#### 3.1 Application to an incoming diagnostic variant

The estimates above are derived for a cohort of $N$ individuals ascertained for the umbrella phenotype $\mathcal{D}$. For diagnostic interpretation, we apply the same model to an incoming proband (not included in the reference cohort) who is ascertained under the same rule and carries a *de novo* variant $v$. Under homogeneous ascertainment, the proband is exchangeable with individuals in the reference cohort. Thus, if $n_{\text{cohort}}$ copies of $v$ were observed in the cohort and the incoming proband carries one additional copy, we use the updated count

$$n = n_{\text{cohort}} + 1. \tag{S3.21}$$

Because $N \gg 1$, replacing the cohort size $N$ by $N + 1$ has negligible effect on the mutational expectation:

$$(N + 1)\mathbb{P}(v) \approx N\mathbb{P}(v) = \mu.$$

Therefore, the count model and estimators from the previous section can be applied directly to the updated count $n$ and expectation $\mu$. For an individual proband, the resulting estimate $\widehat{T}_{\mathcal{D},v}$ is interpreted as the probability, under the model, that the observed *de novo* variant explains the proband's phenotype within the umbrella ascertainment category $\mathcal{D}$.

#### 3.2 Loss-of-function variants within a gene

For correctly annotated loss-of-function variants, we assume that variants within the same gene are functionally equivalent. Let $\mathcal{V}_{g,\text{LoF}}$ denote the set of all possible LoF variants in gene $g$, and define the cohort-level mutational expectation for this set as

$$\mu_{g,\text{LoF}} = N \sum_{v \in \mathcal{V}_{g,\text{LoF}}} \mathbb{P}(v), \tag{S3.22}$$

or equivalently the corresponding cohort-scaled mutational expectation from the ASCEND summary statistics. Under realistic conditions, all of the estimators from the previous chapter remain applicable to the aggregated variants.

#### 3.3 Correction for loss-of-function misannotation

Predicted loss-of-function variants (pLoFs) do not always trigger NMD, thus being functionally heterogeneous [4]. Let the set of predicted LoF variants in gene $g$ be partitioned into misannotations and true LoF variants,

$$\mathcal{V}_{g,\text{pLoF}} = \mathcal{V}_{g,0} \cup \mathcal{V}_{g,D}, \tag{S3.23}$$

where we assume that variants in $\mathcal{V}_{g,0}$ have no disease-related effect (misannotations) and variants in $\mathcal{V}_{g,D}$ share the common LoF effect modeled above (true LoFs).

Let $p_{\text{null}}$ denote the genome-wide fraction of the pLoF mutational target corresponding to misannotations,

$$p_{\text{null}} = \mathbb{E}\left[\frac{\sum_{v \in \mathcal{V}_{g,0}} \mathbb{P}(v)}{\sum_{v \in \mathcal{V}_{g,\text{pLoF}}} \mathbb{P}(v)}\right]. \tag{S3.24}$$

Let $\phi_{g,\text{LoF}}$ denote the penetrance of a true LoF variant in gene $g$ for the associated condition. For an observed pLoF annotation, the probability of satisfying the umbrella phenotype is then approximated by

$$\begin{align}
\mathbb{P}(\mathcal{D} \mid \text{pLoF}) &\approx p_{\text{null}} p_{\mathcal{D}} + (1 - p_{\text{null}}) \left\{\phi_{g,\text{LoF}} + p_{\mathcal{D}}(1 - \phi_{g,\text{LoF}})\right\} \tag{S3.25a} \\
&= (1 - p_{\text{null}})\phi_{g,\text{LoF}} + p_{\mathcal{D}} \left\{1 - (1 - p_{\text{null}})\phi_{g,\text{LoF}}\right\}. \tag{S3.25b}
\end{align}$$

Define the attenuated ascertainment effect

$$\widetilde{\kappa} := \frac{(1 - p_{\text{null}})\phi_{g,\text{LoF}}}{p_{\mathcal{D}}}. \tag{S3.26}$$

Then, by Bayes' theorem,

$$\mathbb{P}(\text{pLoF} \mid \mathcal{D}) = \mathbb{P}(\text{pLoF}) \frac{\mathbb{P}(\mathcal{D} \mid \text{pLoF})}{p_{\mathcal{D}}} \tag{S3.27a}$$

$$\approx \mathbb{P}(\text{pLoF}) \left\{ \widetilde{\kappa} + (1 - \widetilde{\kappa} p_{\mathcal{D}}) \right\} \tag{S3.27b}$$

$$= \mathbb{P}(\text{pLoF}) \left\{ 1 + \widetilde{\kappa}(1 - p_{\mathcal{D}}) \right\}. \tag{S3.27c}$$

Thus, LoF misannotation has the same mathematical form as the core enrichment model, but with $\kappa$ replaced by $\widetilde{\kappa} = (1 - p_{\text{null}})\kappa$.

The corresponding DCP for an observed annotated pLoF variant is

$$\widetilde{T} = \frac{\widetilde{\kappa}}{1 + \widetilde{\kappa}(1 - p_{\mathcal{D}})}. \tag{S3.28}$$

Because only a fraction $1 - p_{\text{null}}$ of annotated pLoF variants can be true LoF alleles, the realm of definition is reduced:

$$0 \leq \widetilde{\kappa} \leq \frac{1 - p_{\text{null}}}{p_{\mathcal{D}}}, \tag{S3.29a}$$

$$0 \leq \widetilde{T} \leq \frac{1 - p_{\text{null}}}{1 - p_{\text{null}}(1 - p_{\mathcal{D}})}. \tag{S3.29b}$$

Equivalently, defining

$$\widetilde{T}_1 := 1 - \widetilde{T}(1 - p_{\mathcal{D}}), \tag{S3.30}$$

we have

$$\widetilde{T}_1 \in \left[ \frac{p_{\mathcal{D}}}{1 - p_{\text{null}}(1 - p_{\mathcal{D}})}, 1 \right]. \tag{S3.31}$$

Therefore, the unbound density from Eq. S3.15 can be used with an adjusted lower bound. Let

$$a_{\text{null}} := \frac{p_{\mathcal{D}}}{1 - p_{\text{null}}(1 - p_{\mathcal{D}})}.$$

Then

$$f(\widetilde{T}_1 \mid n, \mu, p_{\mathcal{D}}, p_{\text{null}}) = \frac{f_{\text{Inv-Gamma}}(\widetilde{T}_1 \mid n + 1, \mu)}{F_{n+1}(1) - F_{n+1}(a_{\text{null}})}, \qquad a_{\text{null}} \leq \widetilde{T}_1 \leq 1, \tag{S3.32}$$

and zero otherwise. Here $f_{\text{Inv-Gamma}}(\cdot \mid n + 1, \mu)$ and $F_{n+1}(\cdot)$ denote the inverse-gamma density and CDF with shape $n + 1$ and scale $\mu$. The corrected DCP is obtained by

$$\widetilde{T} = \frac{1 - \widetilde{T}_1}{1 - p_{\mathcal{D}}}. \tag{S3.33}$$

Under realistic values of $p_{\text{null}}$, this correction has a only a limited effect on the posterior mean DCP across most of the parameter range. Intuitively, conditioning on the umbrella phenotype enriches true LoF alleles relative to nonfunctional annotations. When enrichment is strong, most observed pLoF variants among cases are expected to come from the true LoF component; when enrichment is weak, increasing $p_{\text{null}}$ is largely indistinguishable from reducing the effective ascertainment effect. The resulting change in posterior mean DCP is shown in Supplementary Fig. S3.2.

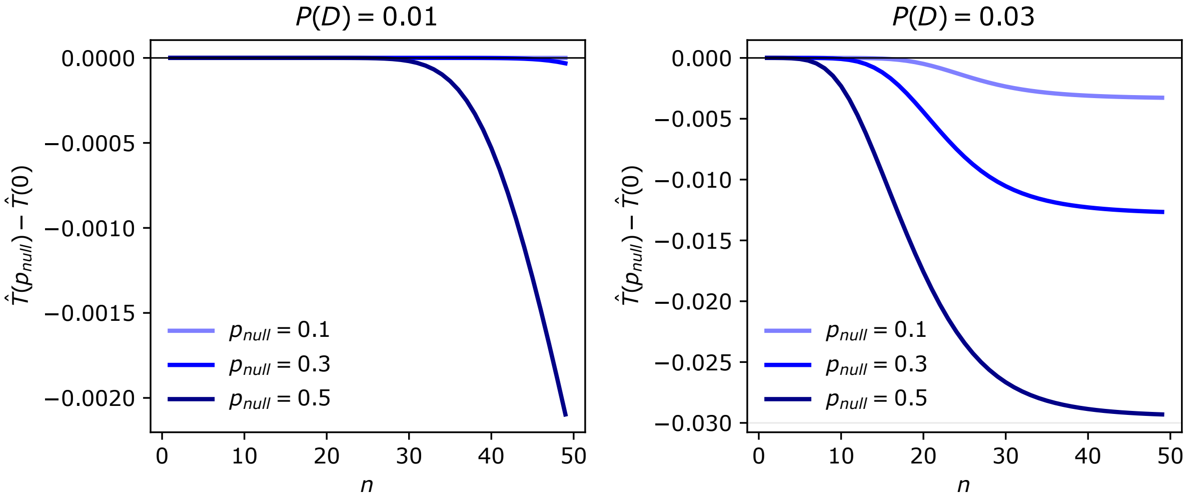


Supplementary Figure S3.2: **Effect of LoF misannotation on posterior mean estimates of diagnostic causal probability.** Difference in posterior mean DCP after applying the pLoF misannotation correction relative to the uncorrected estimate, shown as a function of the observed count $n$. Curves correspond to different values of $p_{\text{null}}$, the fraction of annotated pLoF mutational target assumed to have no functional effect. Two pannels correspond to the assumed prevalence of $\mathcal{D}$ ($p_{\mathcal{D}}$) of 0.01 (left) and 0.03 (right).

### 4 Missense variants

Unlike LoF variants, missense variants within the same gene are functionally heterogeneous. Missense pathogenicity scores provide variant-level information about this heterogeneity and can therefore refine DCP estimates beyond gene-level enrichment alone.

Throughout this section, we work with mutation-rate-weighted score quantiles rather than raw score values. For a given missense score, let $x_v \in [0, 1]$ denote the probability that a randomly generated missense mutation in the same gene has a lower score than $v$. Under the mutation-rate null, $x_v$ is approximately uniformly distributed on $[0, 1]$, whereas pathogenic missense variants are expected to be shifted toward larger values. See Ref. [5] and Supplementary Text S2 for more detail on the calculation and properties of $x_v$.

#### 4.1 Gene-level missense enrichment

The simplest missense estimate ignores score values and uses only gene-level missense enrichment. Let $\mathcal{V}_{g,\text{mis}}$ denote the set of possible missense variants in gene $g$, and let $\mu_{g,\text{mis}}$ denote its cohort-level mutational expectation. If an incoming proband carries a *de novo* missense variant in gene $g$, we use the updated missense count

$$n_{g,\text{mis}} = n_{g,\text{mis}}^{\text{cohort}} + 1, \tag{S3.34}$$

and apply the enrichment-based DCP estimator from Eq. S3.20 with

$$n = n_{g,\text{mis}}, \qquad \mu = \mu_{g,\text{mis}}.$$

This estimate captures the diagnostic information provided by observing an additional missense variant in a gene with excess missense *de novo* variation, but it does not distinguish high-scoring and low-scoring missense variants.

#### 4.2 Genome-wide score-based mixture model

To incorporate score information, we first define a genome-wide score-based mixture model. For a given missense score, let $x$ denote the mutation-rate-weighted score quantile of an observed missense variant. We assume that score quantiles for background missense variants follow the mutation rate null (which is equivalent to the assumption of rarity of disease-causing missenses, result shown in Fig. S3.4 validates this assumption),

$$f_B(x) = 1, \qquad 0 \leq x \leq 1, \tag{S3.35}$$

whereas score quantiles for pathogenic missense variants follow a score-specific density $f_P(x)$. In practice, we estimate $f_P(x)$ from ClinVar Pathogenic missense variants using a two-component Beta mixture,

$$\widehat{f}_{P,s}(x) = \rho_s f_{\text{Beta}}(x \mid \alpha_{s,1}, \beta_{s,1}) + (1 - \rho_s) f_{\text{Beta}}(x \mid \alpha_{s,2}, \beta_{s,2}), \tag{S3.36}$$

where $s$ indexes the score. We fit this model separately for AlphaMissense, PrimateAI-3D, and REVEL by maximum likelihood using ClinVar Pathogenic variants.

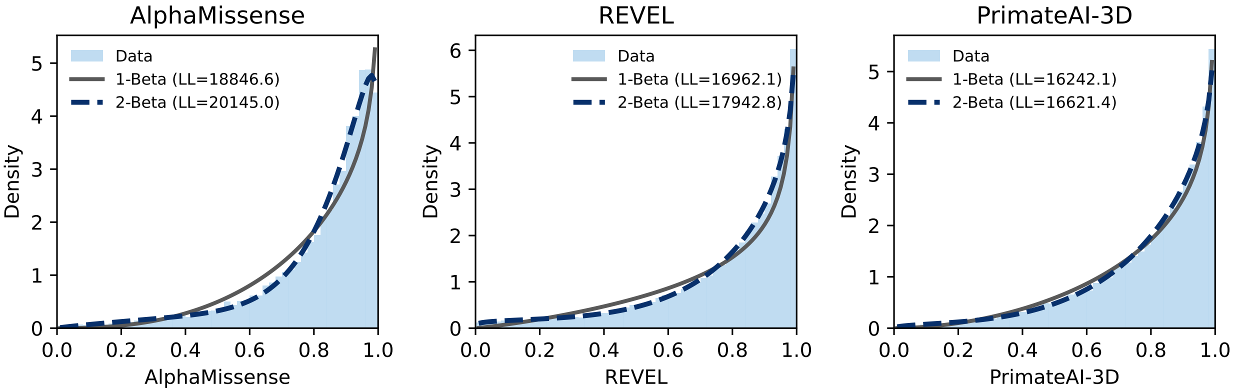



Supplementary Figure S3.3: **Pathogenic missense score distributions estimated from ClinVar variants.** Mutation-rate-weighted score quantiles for ClinVar Pathogenic missense variants (with the analyzed *de novo* mutations excluded) are shown for AlphaMissense, PrimateAI-3D, and REVEL. For each score, the pathogenic score density was approximated by a two-component Beta mixture (dashed lines). Best single-component Beta fits are shown with solid lines.

Let $X_s$ denote the set of mutation-rate-weighted score quantiles for all observed missense variants in diagnostic genes for score $s$. We model these variants as a mixture of pathogenic and background missense variants with genome-wide pathogenic fraction $\theta_s$:

$$\mathcal{L}(\theta_s \mid X_s) = \prod_{x \in X_s} \left[ \theta_s \widehat{f}_{P,s}(x) + (1 - \theta_s) f_B(x) \right]. \tag{S3.37}$$

Using a uniform prior on $\theta_s \in [0, 1]$, the posterior is

$$p(\theta_s \mid X_s) = \frac{\mathcal{L}(\theta_s \mid X_s)}{\int_0^1 \mathcal{L}(t \mid X_s)\, dt}. \tag{S3.38}$$

The posterior mean $\widehat{\theta}_s = \mathbb{E}(\theta_s \mid X_s)$ estimates the genome-wide fraction of observed missense variants in diagnostic genes that are pathogenic according to score $s$.

For a new missense variant with score quantile $x$, the genome-wide score-based estimate is then

$$\widehat{T}_{s,\text{score}}(x) = \frac{\widehat{\theta}_s \widehat{f}_{P,s}(x)}{\widehat{\theta}_s \widehat{f}_{P,s}(x) + (1 - \widehat{\theta}_s) f_B(x)}. \tag{S3.39}$$

Because we assume $f_B(x) = 1$, this reduces to

$$\widehat{T}_{s,\text{score}}(x) = \frac{\widehat{\theta}_s \widehat{f}_{P,s}(x)}{1 + \widehat{\theta}_s \{\widehat{f}_{P,s}(x) - 1\}}.$$

This estimate uses score information alone, with the genome-wide pathogenic fraction $\widehat{\theta}_s$ serving as the prior probability that an observed missense variant in a diagnostic gene is pathogenic.

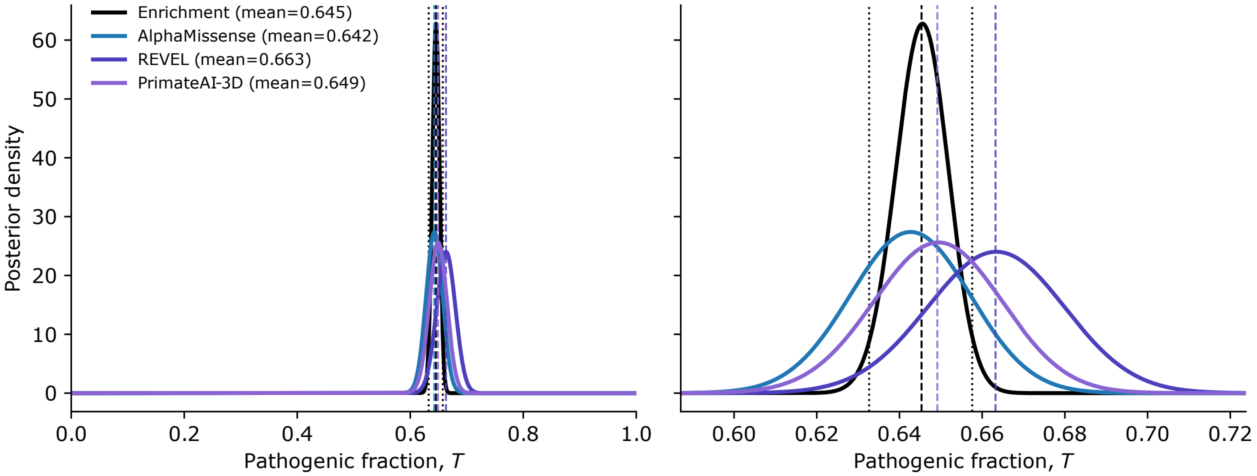


Supplementary Figure S3.4: **Genome-wide DCP estimated from missense score mixtures.** Full range of $T$ (left) and a zoom-in on the peaks (right). The likelihood of the genome-wide missense DCP $\theta_s$ was estimated on the NDD dataset of Kaplanis et al., 2020 from missense variants observed in genes diagnostic fo NDD in Gene2Phenotype (”Definitive” and ”Strong” associations). Score-based estimates are compared with the enrichment-based estimate obtained from gene-level missense overrepresentation.

#### 4.3 Gene-specific score-based mixture model

The genome-wide score model assumes that score informativeness and the fraction of pathogenic missense variants are shared across genes. This may be too restrictive: missense scores can perform differently across genes, and the distribution of pathogenic missense effects may greatly vary between genes [6]. We therefore introduce a gene-specific score model.

For each gene $g$, let $X_{g,s}$ denote the set of score quantiles for observed missense variants in that gene, for score $s$. We define a gene-specific pathogenic fraction $\theta_{g,s}$ and write

$$\mathcal{L}_g(\theta_{g,s} \mid X_{g,s}) = \prod_{x \in X_{g,s}} \left[ \theta_{g,s} \widehat{f}_{P,s}(x) + (1 - \theta_{g,s}) f_B(x) \right]. \tag{S3.40}$$

Additionally, we assume that gene-specific pathogenic fractions are drawn from a score-specific Beta distribution,

$$\theta_{g,s} \sim \mathrm{Beta}(\alpha_s, \beta_s). \tag{S3.41}$$

The hyperparameters are estimated across diagnostic genes by maximizing the marginal likelihood

$$\mathcal{L}(\alpha_s, \beta_s \mid \{X_{g,s}\}) = \prod_g \int_0^1 \mathcal{L}_g(t \mid X_{g,s}) f_{\mathrm{Beta}}(t \mid \alpha_s, \beta_s)\, dt. \tag{S3.42}$$

Given the estimated hyperparameters $\widehat{\alpha}_s$ and $\widehat{\beta}_s$, the posterior distribution of the gene-specific pathogenic fraction is

$$p(\theta_{g,s} \mid X_{g,s}) \propto \mathcal{L}_g(\theta_{g,s} \mid X_{g,s}) f_{\mathrm{Beta}}(\theta_{g,s} \mid \widehat{\alpha}_s, \widehat{\beta}_s). \tag{S3.43}$$

We use the posterior mean

$$\widehat{\theta}_{g,s} = \mathbb{E}(\theta_{g,s} \mid X_{g,s})$$

as the gene-specific prior probability that an observed missense variant in gene $g$ is pathogenic according to score $s$.

For a new missense variant in gene $g$ with score quantile $x$, the gene-specific score-based estimate is

$$\widehat{T}_{g,s,\mathrm{score}}(x) = \frac{\widehat{\theta}_{g,s} \widehat{f}_{P,s}(x)}{\widehat{\theta}_{g,s} \widehat{f}_{P,s}(x) + (1 - \widehat{\theta}_{g,s}) f_B(x)}. \tag{S3.44}$$

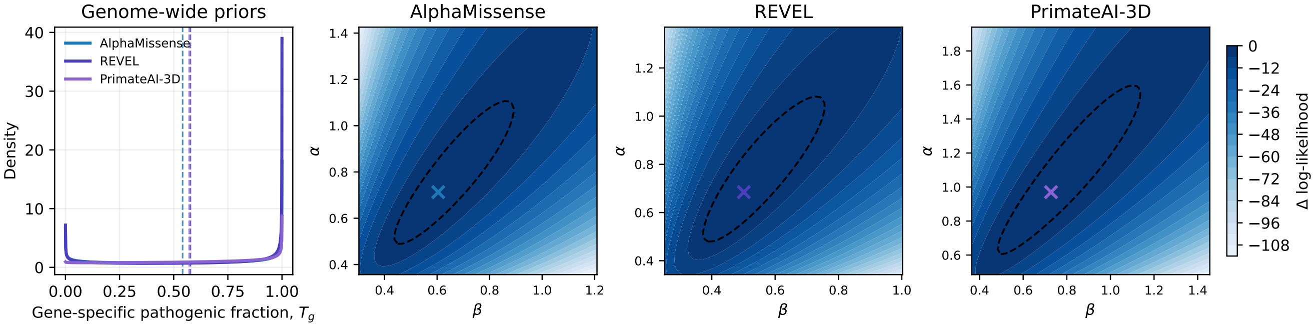


Supplementary Figure S3.5: **Hierarchical gene-specific DCP model for missense scores.** Left: fitted Beta distributions describing gene-specific pathogenic fractions for the three missense scores. Right: likelihood surfaces for the Beta hyperparameters estimated from diagnostic genes (Gene2Phenotype ”Definitive” and ”Strong” associations). The fitted distributions are skewed toward high pathogenic fractions, with a smaller component of genes showing limited score informativeness or limited missense pathogenic signal.

#### 4.4 Combining missense enrichment and score information

The estimates above use either gene-level missense enrichment or score distributions. The final missense estimate combines both sources of information. Let

$$f_{\text{enrich}}(T \mid n, \mu, p_{\mathcal{D}})$$

denote the enrichment-based normalized likelihood for DCP from Eq. S3.15 after transformation from $T_1$ to $T$. Let $\mathcal{L}_g(T \mid X_{g,s})$ denote the gene-specific score likelihood from Eq. S3.40, with $\theta_{g,s}$ identified with the missense pathogenic fraction $T$. Assuming that the missense count and the observed score values are conditionally independent given $T$, we define the combined posterior as

$$p(T \mid n, \mu, p_{\mathcal{D}}, X_{g,s}) \propto f_{\text{enrich}}(T \mid n, \mu, p_{\mathcal{D}}) \mathcal{L}_g(T \mid X_{g,s}). \tag{S3.45}$$

After normalization over $T \in [0, 1]$, the combined estimate is

$$\widehat{T}_{g,s,\text{comb}} = \mathbb{E}(T \mid n, \mu, p_{\mathcal{D}}, X_{g,s}). \tag{S3.46}$$

For a focal missense variant with score quantile $x$, this combined estimate is used as the prior probability in the score-based update,

$$\begin{aligned}
\widehat{T}_{g,s,\text{comb}}(x) &= \frac{\widehat{T}_{g,s,\text{comb}} \widehat{f}_{P,s}(x)}{\widehat{T}_{g,s,\text{comb}} \widehat{f}_{P,s}(x) + \{1 - \widehat{T}_{g,s,\text{comb}}\} f_B(x)} \\
&= \frac{\widehat{T}_{g,s,\text{comb}} \widehat{f}_{P,s}(x)}{\widehat{T}_{g,s,\text{comb}} \{\widehat{f}_{P,s}(x) - 1\} + 1},
\end{aligned} \tag{S3.47}$$

This final estimate incorporates both the excess of missense *de novo* variation in the gene and the pathogenicity information provided by the observed score value.

### 5 Benchmarking on the clinitian-reviewed diagnoses

We benchmarked the diagnostic statistics using clinician-reviewed diagnostic labels from the Undiagnosed Diseases Network (UDN) of predominantly NDD patients and from the Pediatric Cardiac Genomics Consortium (PCGC) of CHD patients. For NDD, we obtained DCP predictions using the approximately homogeneous NDD cohort published by Kaplanis et al. [7]. As the UDN patients are not included in the reference cohort, we applied correction to the number of observed variants from Eq. S3.34. For PCGC, because the patients come from the same cohort that was used to adjust the hyperparameters, the correction was not applied. Next, we evaluated prediction for both LoF and missense variants jointly: LoF variants were scored using the gene-level enrichment model described above with

CES genes removed, whereas missense variants were scored using the four alternative procedures outlined above. Performance was assessed using receiver operating characteristic curves, treating the clinician-reviewed diagnostic labels as the ground truth (Supplementary Fig. S3.6).

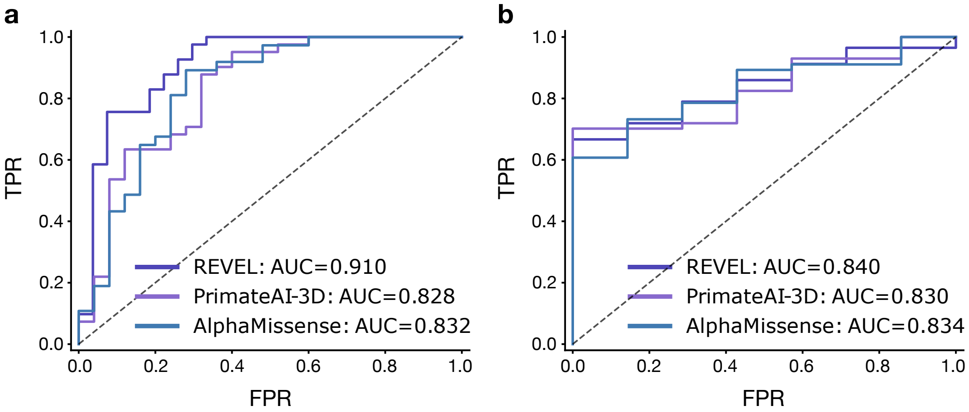


Supplementary Figure S3.6: **Benchmarking diagnostic statistics in the Undiagnosed Diseases Network (a) and Pediatric Cardiac Genomics Consortium (b).** Receiver operating characteristic curves were computed using clinician-reviewed diagnostic labels for observed *de novo* variants. Each curve includes both LoF and missense variants. LoF variants were scored using the gene-level enrichment model, whereas the different curves correspond to alternative missense scores.

### 6 Sensitivity to misspecification of parameters

The enrichment-based DCP estimator depends on two parameters that may not be known precisely in practice: the fraction of misannotated pLoF variants, $p_{\text{null}}$, and the prevalence of the umbrella phenotype, $p_D$. Additionally, when DCP is estimated using the same data that established statistical evidence for gene–disease association, the estimates may be affected by the winner's curse. Below, we assess the sensitivity of DCP estimates to these factors.

#### 6.1 Misspecification of $p_{\text{null}}$

As shown in Section 3.3, the fraction of misannotated pLoF variants affects DCP estimates by restricting the range of admissible ascertainment effects. Because the degree of pLoF misannotation may vary across genes and is generally unknown, we examined the sensitivity of the posterior mean DCP estimate to misspecification of $p_{\text{null}}$.

We considered a reference value of $p_{\text{null}} = 0.3$ and varied the assumed value between 0 and 0.6, for several values of the umbrella phenotype prevalence and mutational expectation. For each combination of parameters and observed variant count, we calculated the difference between DCP estimates obtained under the assumed and reference values of $p_{\text{null}}$ (Supplementary Fig. S3.7).

The effect of misspecification was generally small, particularly for low values of $p_D$. This robustness arises because disease ascertainment enriches true LoF variants relative to misannotated variants. The effect of $p_{\text{null}}$ becomes more pronounced when the observed enrichment approaches the upper bound imposed by the assumed fraction of true LoF variants.

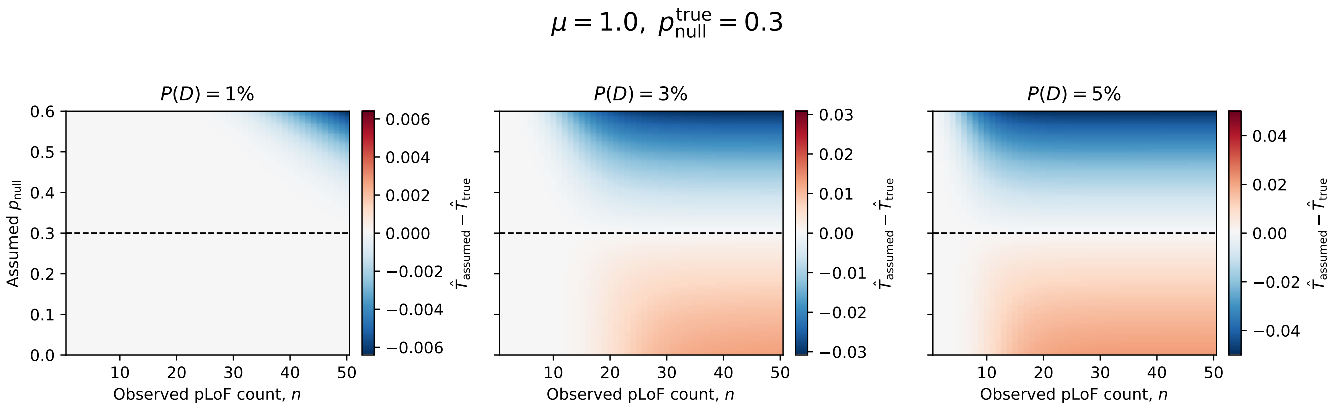


Supplementary Figure S3.7: **Sensitivity of DCP estimates to misspecification of the pLoF misannotation fraction.** Differences between posterior mean DCP estimates obtained under assumed values of $p_{\text{null}}$ and a reference value of $p_{\text{null}} = 0.3$, as a function of the observed pLoF variant count. Panels correspond to umbrella phenotype prevalences of 1%, 3%, and 5%. Horizontal dashed lines indicate correct specification of $p_{\text{null}}$. Note the different color scales across panels.

#### 6.2 Misspecification of $p_D$

Unlike the enrichment itself, the relationship between enrichment and DCP depends on the population prevalence of the umbrella phenotype, $p_D$. Because this prevalence may be difficult to estimate precisely, particularly for broad and clinically heterogeneous phenotypes, we assessed the sensitivity of DCP estimates to misspecification of $p_D$.

We considered reference prevalence values of 0.01, 0.03, and 0.05 and varied the assumed prevalence between one-fifth and five times its reference value. We then calculated the resulting change in the posterior mean DCP estimate across a range of observed variant counts (Supplementary Fig. S3.8).

For the parameter range considered, modest misspecification of $p_D$ generally resulted in small changes in DCP estimates. The effect was more pronounced for more prevalent umbrella phenotypes. However, we note that more prevalent phenotypes tend to be estimated with greater precision.

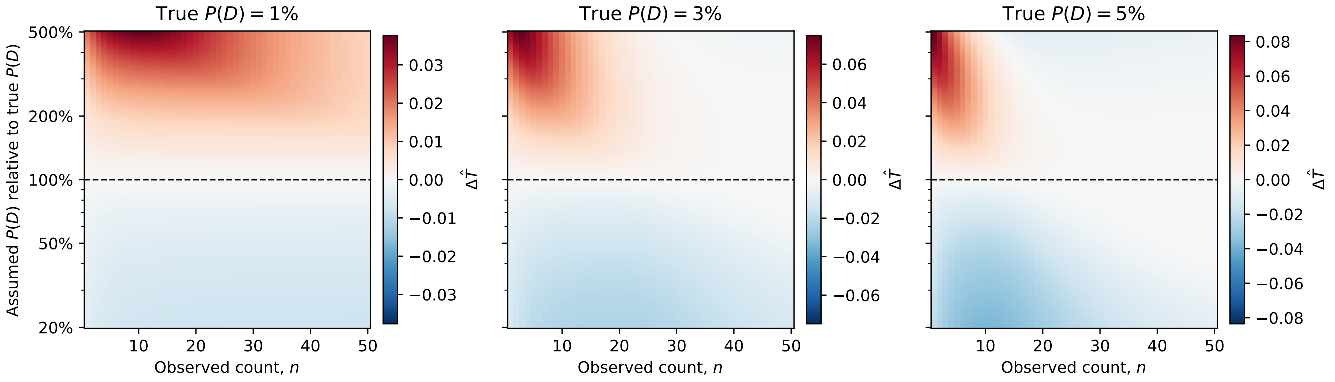


Supplementary Figure S3.8: **Sensitivity of DCP estimates to misspecification of umbrella phenotype prevalence.** Differences between posterior mean DCP estimates obtained under assumed and reference values of $p_D$, for a mutational expectation of $\mu = 1$. Panels correspond to reference prevalence values of 1%, 3%, and 5%. The assumed prevalence is expressed relative to its reference value on a logarithmic scale. Horizontal dashed lines indicate correct specification of $p_D$. Note the different color scales across panels.

#### 6.3 Winner's curse effect

When DCP is estimated for genes selected on the basis of statistical evidence for disease association in the same cohort, upward fluctuations in observed variant counts may lead to systematically inflated DCP estimates. To quantify this effect, we considered the count model introduced in Section 2, with

$$N \sim \text{Pois}(Y), \qquad Y = \mu\{1 + \kappa(1 - p_D)\}. \tag{S3.48}$$

For a one-sided Poisson enrichment test at significance level $\alpha$, define the minimum count required for statistical significance as

$$c_\alpha(\mu) = \min\left\{c : \mathbb{P}\{X \geq c \mid X \sim \text{Pois}(\mu)\} \leq \alpha\right\}. \tag{S3.49}$$

Let $\hat{T}(n)$ denote the posterior mean DCP estimate obtained for an observed count $n$, and let

$$q_\alpha(Y) = \mathbb{P}\{N \geq c_\alpha(\mu) \mid Y\} \tag{S3.50}$$

denote the probability of passing the significance threshold. The expected DCP estimate conditional on statistical significance is then

$$\mathbb{E}\left[\hat{T}(N) \mid N \geq c_\alpha(\mu)\right] = \frac{\sum_{n=c_\alpha(\mu)}^{\infty} \hat{T}(n)\mathbb{P}\{N = n \mid Y\}}{q_\alpha(Y)}. \tag{S3.51}$$

We distinguish the total conditional estimation bias,

$$B_{\text{cond}} = \mathbb{E}\left[\hat{T}(N) \mid N \geq c_\alpha(\mu)\right] - T, \tag{S3.52}$$

where $T$ is the true DCP, from the change in the expected estimate attributable specifically to selection,

$$B_{\text{sel}} = \mathbb{E}\left[\hat{T}(N) \mid N \geq c_\alpha(\mu)\right] - \mathbb{E}\left[\hat{T}(N)\right]. \tag{S3.53}$$

Both quantities were evaluated numerically using the posterior mean estimator with its full parameter-space restrictions.

As expected, the winner's curse effect is most pronounced for genes with small mutational expectations and modest ascertainment effects, where statistical significance requires a substantial upward fluctuation in the observed variant count. The effect diminishes with increasing ascertainment effect and mutational expectation (Supplementary Fig. S3.9).

Although conditional estimation bias may be substantial, the probability of selecting a gene under weak enrichment is small. To illustrate this distinction, we additionally considered the probability-weighted conditional bias,

$$B_{\text{weighted}} = q_\alpha(Y)B_{\text{cond}}. \tag{S3.54}$$

Across the parameter range considered, the magnitude of this quantity was considerably smaller than that of the conditional bias.

Nevertheless, conditioning on statistical significance may result in inflated DCP estimates for individual newly discovered disease-associated genes.

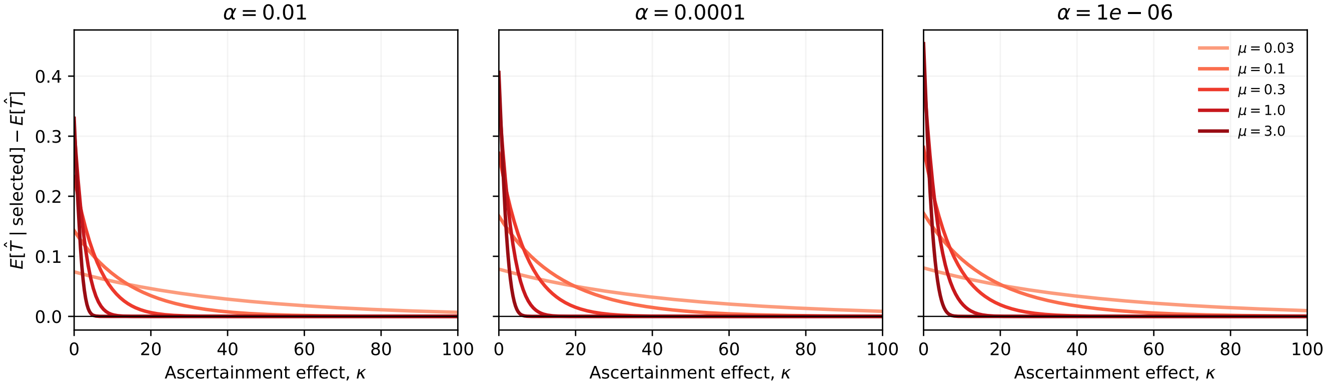


Supplementary Figure S3.9: **Effect of selection on statistical significance on DCP estimates.** Difference between the expected posterior mean DCP conditional on passing a Poisson enrichment significance threshold and its unconditional expectation (Eq. S3.53). Curves correspond to different mutational expectations $\mu$, and panels correspond to significance thresholds of $10^{-2}$, $10^{-4}$, and $10^{-6}$. The umbrella phenotype prevalence is fixed at $p_D = 0.01$.

### 7 Sensitivity to assumptions about genetic architecture

The model above assumes that $\mathcal{D}$ is an umbrella phenotype composed of many distinct specific conditions $\mathcal{A} \subset \mathcal{D}$, each rare relative to $\mathcal{D}$. Under this architecture, an observed variant $v$ may be associated with one specific condition $\mathcal{A}_v$, while a carrier of $v$ may satisfy the umbrella phenotype $\mathcal{D}$ for reasons unrelated to $\mathcal{A}_v$. This is the source of the background term in Eq. S3.3 that makes both the concept and estimates of $T_{\mathcal{D},v}$ nontrivial.

Here, we examine how the interpretation changes under alternative genetic architectures of $\mathcal{D}$.

#### 7.1 Homogeneous phenotype

First, consider the limiting case in which the ascertained phenotype is homogeneous: the umbrella phenotype $\mathcal{D}$ coincides with the variant-associated condition $\mathcal{A}_v$. In this case, there are no other conditions within the ascertainment category that can explain inclusion in the cohort. Therefore,

$$
\begin{aligned}
\mathbb{P}(\mathcal{D} \mid v) &= \mathbb{P}(\mathcal{A}_v \mid v) + \mathbb{P}(\mathcal{D} \setminus \mathcal{A}_v \mid v) \\
&= \mathbb{P}(\mathcal{A}_v \mid v),
\end{aligned}
\tag{S3.55}
$$

because $\mathcal{D} \setminus \mathcal{A}_v = \emptyset$. Consequently, for a true disease-associated variant,

$$
T_{\mathcal{D},v} = \mathbb{P}(\mathcal{A}_v \mid v, \mathcal{D}) = 1. \tag{S3.56}
$$

Thus, in a perfectly homogeneous ascertainment phenotype, DCP is degenerate: if the variant is truly associated with the condition and the proband has that condition, the variant is ultimately causal. Diagnostic uncertainty in this limiting case arises primarily from annotation errors.

Same as above, suppose that a fraction $p_{\text{null}}$ of variants in the annotated class are null variants, while the remaining fraction $1 - p_{\text{null}}$ are causal for $\mathcal{D}$. Let $\phi$ denote the penetrance of a true disease-causing variant. Then

$$
\mathbb{P}(\mathcal{D} \mid v) \approx p_{\text{null}} p_{\mathcal{D}} + (1 - p_{\text{null}})\phi, \tag{S3.57a}
$$

$$
\frac{\mathbb{P}(v \mid \mathcal{D})}{\mathbb{P}(v)} \approx p_{\text{null}} + \frac{(1 - p_{\text{null}})\phi}{p_{\mathcal{D}}}. \tag{S3.57b}
$$

Defining

$$
\widetilde{\kappa} := \frac{(1 - p_{\text{null}})\phi}{p_{\mathcal{D}}}, \tag{S3.58}
$$

the probability that an observed annotated variant in a $\mathcal{D}$-ascertained individual is causal is just

$$\widetilde{T} = \frac{(1 - p_{\text{null}})\phi}{(1 - p_{\text{null}})\phi + p_{\text{null}} p_{\mathcal{D}}} = \frac{\widetilde{\kappa}}{\widetilde{\kappa} + p_{\text{null}}}. \tag{S3.59}$$

When $p_{\text{null}} = 0$, this reduces to $\widetilde{T} = 1$, as expected. For typical values of $p_{\text{null}}$ in the range of 10–30% [4, 8], $\widetilde{T}$ remains close to one if the ascertainment-related enrichment is strong. It decreases only when the disease-associated component is weak enough that the null background term $p_{\text{null}} p_{\mathcal{D}}$ becomes comparable to $(1 - p_{\text{null}})\phi$.

This homogeneous regime is useful as a boundary case, but it is not the setting targeted by the main diagnostic framework. It may approximate highly specific syndromic diagnoses, where the ascertainment category is already close to the variant-associated condition, and therefore there is little uncertainty about diagnosis in the first place. For broad and genetically heterogeneous phenotypes, such as NDD, the core umbrella-phenotype model is more appropriate because these broad phenotypes encompass many distinct genetic conditions.

#### 7.2 Two homogeneous conditions

Next, consider an ascertained phenotype composed of two homogeneous conditions,

$$\mathcal{D} = \mathcal{A}_1 \cup \mathcal{A}_2.$$

Let

$$\pi := \mathbb{P}(\mathcal{A}_1 \mid \mathcal{D}), \qquad 1 - \pi := \mathbb{P}(\mathcal{A}_2 \mid \mathcal{D}),$$

so that, to the first order approximation,

$$\mathbb{P}(\mathcal{A}_1) \approx \pi p_{\mathcal{D}}, \qquad \mathbb{P}(\mathcal{A}_2) \approx (1 - \pi) p_{\mathcal{D}}.$$

Assume that $v$ is associated with $\mathcal{A}_1$ and does not affect the probability of $\mathcal{A}_2$. Let

$$\phi_v := \mathbb{P}(\mathcal{A}_1 \mid v)$$

denote the penetrance of $v$ for $\mathcal{A}_1$. Then the probability that a carrier of $v$ satisfies the umbrella phenotype is

$$\begin{align}
\mathbb{P}(\mathcal{D} \mid v) &= \mathbb{P}(\mathcal{A}_1 \mid v) + \mathbb{P}(\mathcal{A}_2 \mid \mathcal{A}_1^c, v)\mathbb{P}(\mathcal{A}_1^c \mid v) \notag \\
&\approx \phi_v + (1 - \pi) p_{\mathcal{D}} (1 - \phi_v). \tag{S3.60}
\end{align}$$

The only difference from the case of Eq. S3.3 is the coefficient of the background term: because $\mathcal{A}_1$ accounts for a fraction $\pi$ of the ascertainment phenotype, only the remaining fraction $1 - \pi$ can explain ascertainment through conditions unrelated to $v$.

By Bayes' theorem,

$$\begin{align}
\mathbb{P}(v \mid \mathcal{D}) &= \mathbb{P}(v) \frac{\mathbb{P}(\mathcal{D} \mid v)}{p_{\mathcal{D}}} \tag{S3.61a} \\
&\approx \mathbb{P}(v) \left\{ \frac{\phi_v}{p_{\mathcal{D}}} + (1 - \pi)(1 - \phi_v) \right\}. \tag{S3.61b}
\end{align}$$

Defining

$$\widetilde{\kappa} := \frac{\phi_v}{p_{\mathcal{D}}}, \tag{S3.62}$$

we obtain

$$\mathbb{P}(v \mid \mathcal{D}) \approx \mathbb{P}(v) \left\{ \widetilde{\kappa} + (1 - \pi)(1 - \widetilde{\kappa} p_{\mathcal{D}}) \right\}. \tag{S3.63}$$

The corresponding expression of DCP is then

$$\begin{align}
\widetilde{T} = \mathbb{P}(\mathcal{A}_1 \mid v, \mathcal{D}) &= \frac{\mathbb{P}(\mathcal{A}_1 \mid v)}{\mathbb{P}(\mathcal{D} \mid v)} \notag \\
&\approx \frac{\widetilde{\kappa}}{\widetilde{\kappa} + (1 - \pi)(1 - \widetilde{\kappa} p_{\mathcal{D}})}. \tag{S3.64}
\end{align}$$

By symmetry, if $v$ is associated with $\mathcal{A}_2$ instead of $\mathcal{A}_1$, the background coefficient becomes $\pi$ rather than $1 - \pi$:

$$\mathbb{P}(v \mid \mathcal{D}) \approx \mathbb{P}(v) \left\{ \widetilde{\kappa} + \pi(1 - \widetilde{\kappa} p_{\mathcal{D}}) \right\}. \tag{S3.65}$$

This two-condition model interpolates between the homogeneous and highly heterogeneous regimes. When the focal condition accounts for a non-negligible fraction of the ascertained phenotype $\mathcal{D}$, the background probability of satisfying $\mathcal{D}$ for reasons unrelated to $v$ is reduced linearly with $\pi$, and the resulting DCP is higher than under the main model for the same enrichment. The main model is recovered as the limit case in which the focal condition is rare within the umbrella phenotype, i.e. $\pi \to 0$.

#### 7.3 Multiple homogeneous conditions with one focal variant

The same argument extends directly to a phenotype composed of many homogeneous conditions. Suppose that $v$ is associated with a focal condition $\mathcal{A}_v \subset \mathcal{D}$, and let

$$\pi_v := \mathbb{P}(\mathcal{A}_v \mid \mathcal{D})$$

denote the fraction of the umbrella phenotype attributable to that focal condition in the population. In other words, we are simply considering $\mathcal{D} = \{\mathcal{A}_v, \mathcal{A}_v^c\}$ with $\pi$ being the fraction of elements of $\mathcal{D}$ belonging to $\mathcal{A}_v$. If $v$ does not affect the remaining components of $\mathcal{D}$, then Eq. S3.63 is recovered and the rest of the argument for the two-condition case applies.

#### 7.4 Oligogenic component of $\mathcal{D}$

Above we assume that, for any given proband, the contribution of multiple independently occurring *de novo* variants to the same specific condition is negligible relative to the contribution of a single causal variant. Here, we examine the effect of relaxing this assumption.

Suppose that an observed variant $v_1$ is associated with a specific condition $\mathcal{A}_{v_1} \subset \mathcal{D}$, and that a second *de novo* variant $v_2$ can modify the probability of developing the same condition. Let

$$\mu_2 := \mathbb{P}(v_2)$$

denote the baseline probability of observing $v_2$, or [more generally] the aggregate mutational target of a class of possible second-hit variants. Assume that $v_1$ and $v_2$ occur independently. Define

$$\phi_{10} := \mathbb{P}(\mathcal{A}_{v_1} \mid v_1, v_2^c), \qquad \phi_{11} := \mathbb{P}(\mathcal{A}_{v_1} \mid v_1, v_2),$$

where $\phi_{10}$ is the penetrance of $v_1$ in the absence of the second hit and $\phi_{11}$ is the penetrance when both variants are present.

Then the probability that a carrier of $v_1$ satisfies the umbrella phenotype is

$$\begin{align}
\mathbb{P}(\mathcal{D} \mid v_1) &= \mathbb{P}(\mathcal{D} \mid v_1, v_2)\mathbb{P}(v_2) + \mathbb{P}(\mathcal{D} \mid v_1, v_2^c)\mathbb{P}(v_2^c) \tag{S3.66a} \\
&\approx \mu_2\{\phi_{11} + p_{\mathcal{D}}(1 - \phi_{11})\} + (1 - \mu_2)\{\phi_{10} + p_{\mathcal{D}}(1 - \phi_{10})\} \tag{S3.66b} \\
&= \phi_{10} + p_{\mathcal{D}}(1 - \phi_{10}) + \mu_2(1 - p_{\mathcal{D}})(\phi_{11} - \phi_{10}). \tag{S3.66c}
\end{align}$$

Thus, the second-hit contribution enters only through the product

$$\mu_2(\phi_{11} - \phi_{10}),$$

which is the mutational target of the second-hit class multiplied by the increase in penetrance caused by the second hit. Thus, the contribution of the second-hit term is negligible unless $\mu_2|\phi_{11} - \phi_{10}|$ is comparable to $\phi_{10}$. Because the aggregate mutational target of realistically plausible second-hit *de novo* variants is expected to be small, substantial bias requires either a large second-hit target or a large increase in penetrance when both variants are present. For example, even if $\mu_2 \leq 0.05$, the penetrance increment $\phi_{11} - \phi_{10}$ would need to be on the order of twenty times the single-hit penetrance contribution to dominate the enrichment signal. Thus, under realistic mutational targets, oligogenic effects are expected to have limited impact on DCP estimates unless double-mutant penetrance is dramatically higher than single-variant penetrance or the relevant second-hit class is very broad.
